## Supplementary material for "Synthetic Longitudinal Cohorts From Aggregate PACIFIC Data: Nonidentifiability and Conditional Uncertainty": COMPLETE_CODE: AI_WORKFLOW_DISCLOSURE.md

# AI workflow disclosure

OpenAI Codex based on GPT-6 assisted implementation, checking, source searches and English document preparation. The investigator confirmed that the same version was used for earlier phases. Exact API snapshot/release identifier was not recorded. No model was trained or fine-tuned.

The task used iterative instructions in Spanish, source documents and explicit numerical requirements: preserve the basal model and reserved checks; keep the synthetic-cohort project separate; report favorable and unfavorable results; do not invent missing results; review the supplied reviewer report; implement scientifically justified revisions; disclose the AI version, absence of funding and ethics nonapplicability.

This file summarizes the workflow. It is not a verbatim record of all earlier prompts or an assertion that a complete machine transcript was archived. The scientific reproducibility record is the executable code, numerical inputs, configuration, seeds, outputs and tests. The language model did not sample patient histories. No participant-level clinical data were used. Investigators retain responsibility for interpretation and final approval before external submission.

GAMER source: Luo X et al. BMJ Evid Based Med. 2025;30:390–400. https://doi.org/10.1136/bmjebm-2025-113825
