## Supplementary material for "Synthetic Longitudinal Cohorts From Aggregate PACIFIC Data: Nonidentifiability and Conditional Uncertainty": COMPLETE_CODE: joint_engine.py

```
"""Age-of-response process and restricted, paired death-time transports."""
from __future__ import annotations
import heapq
import math
import numpy as np
import survival_engine as survival


def inverse_clock(budgets, clocks, values):
    t=np.interp(budgets,values,clocks)
    return np.where(budgets<=values[-1],t,np.inf)


def simulate_age_clock(n,rng,model,clocks):
    if n%model.config['cohort_n']:
        raise ValueError('N must preserve the exact 443/476 eligibility ratio')
    h=model.H; m_count=n*model.config['measurable_n']//model.config['cohort_n']
    measurable=np.zeros(n,dtype=bool);measurable[:m_count]=True;rng.shuffle(measurable)
    first_budget=rng.exponential(size=n)
    t_m=inverse_clock(first_budget,clocks['grid'],clocks['K_M'])
    t_u=inverse_clock(first_budget,clocks['grid'],clocks['H_gamma'])
    first=np.where(measurable,t_m,t_u)
    finite=np.isfinite(first)
    response=np.zeros(n,dtype=bool)
    selection=rng.random(n)
    idx=np.flatnonzero(finite&measurable)
    time=first[idx]
    hg=np.interp(time,clocks['grid'],clocks['H_gamma'])
    cm=model.C(time)-model.unmeasurable*np.exp(-hg)
    alpha=model.f(time)/cm; gamma=model.gamma(time)
    response[idx]=selection[idx]<alpha/(alpha+gamma)
    onset=np.where(response,first,np.inf)
    # Draw conditional DOR independently of response onset, only within the
    # published duration horizon. Infinity means DOR>60, without a fake event.
    duration_rates=[dict(start=float(a),end=float(b),**{'lambda':float(v),'mu':float(v)})
                    for a,b,v in zip(model.dor_times[:-1],model.dor_times[1:],model.dor_hazards)]
    duration_rates[-1]['end']=math.inf
    duration=survival.event_times(np.zeros(n),rng.exponential(size=n),duration_rates,'lambda',60.)
    duration=np.where(response,duration,np.inf)
    response_end=onset+duration
    p=np.where(response,response_end,first)
    p=np.where(p<=h,p,np.inf)
    death=survival.event_times(p,rng.exponential(size=n),model.rates,'mu',h)
    result=dict(measurable=measurable,response=response,onset=onset,
                duration=duration,response_end=response_end,pfs=p,death=death)
    validate(result,model.config)
    return result


def restricted_death_transport(pfs,death,response,rng,response_first):
    """Assign the same finite death slots only to patients already in P.

    Greedy binary-priority matching extremizes the number of responders
    assigned a death by H. Random priorities break ties within each group.
    Original feasible assignment proves every required death slot can be filled.
    Censored death placeholders remain ungenerated rather than dates at H.
    """
    if np.any(death<pfs):raise ValueError('Input death assignment is infeasible')
    finite_entries=np.flatnonzero(np.isfinite(pfs))
    order=finite_entries[np.argsort(pfs[finite_entries])]
    slots=np.sort(death[np.isfinite(death)])
    out=np.full(len(pfs),np.inf);tie=rng.random(len(pfs));heaps=[[],[]];j=0
    preference=int(response_first)
    for when in slots:
        while j<len(order) and pfs[order[j]]<=when:
            i=int(order[j]);heapq.heappush(heaps[int(response[i])],(tie[i],i));j+=1
        group=preference if heaps[preference] else 1-preference
        if not heaps[group]:raise ValueError('No supported assignment for a death slot')
        _,i=heapq.heappop(heaps[group]);out[i]=when
    if np.any(out<pfs) or not np.array_equal(np.sort(out),np.sort(death)):
        raise ValueError('Transport failed support or marginal invariants')
    return out


def validate(paths,config):
    n=len(paths['pfs']);h=config['horizon_months']
    if paths['measurable'].sum()!=n*config['measurable_n']//config['cohort_n']:
        raise ValueError('Eligibility denominator changed')
    r=paths['response'];u=paths['onset'];v=paths['duration'];p=paths['pfs'];d=paths['death']
    if np.any(r&~paths['measurable']) or not np.array_equal(r,np.isfinite(u)):
        raise ValueError('Response eligibility or onset invalid')
    if np.any(u[r]<config['onset_knots'][0]) or np.any(u[r]>=config['onset_knots'][-1]):
        raise ValueError('Response outside assumed onset support')
    if np.any(v[r]<0) or np.any(u[r]>=p[r]):
        raise ValueError('Response does not precede PFS event')
    ended=r&np.isfinite(p)
    if not np.allclose(p[ended],u[ended]+v[ended],atol=1e-12,rtol=0):
        raise ValueError('DOR event is not the first PFS event')
    if np.any(r&~np.isfinite(p)&((u+v)<=h)):
        raise ValueError('Unreported response-ending event within horizon')
    survival.validate_paths(p,d,h)
    rm=restricted_times(paths,h)
    if np.min(rm)<-1e-12 or not np.allclose(rm.sum(axis=1),h,atol=1e-10,rtol=0):
        raise ValueError('Invalid joint restricted state times')


def restricted_times(paths,h):
    s=survival.state_times(paths['pfs'],paths['death'],h)
    r=np.zeros(len(s));idx=paths['response']
    r[idx]=np.minimum(paths['response_end'][idx],h)-paths['onset'][idx]
    return np.column_stack([r,s[:,0]-r,s[:,1],s[:,2]])


def occupancy(paths,t):
    r=(paths['onset']<=t)&(paths['response_end']>t)
    s=survival.occupancy(paths['pfs'],paths['death'],t)
    return np.column_stack([r,s[:,0]&~r,s[:,1],s[:,2]])


def metrics(paths,config):
    out={};h=config['horizon_months']
    for t in config['landmarks']:
        occ=occupancy(paths,t).mean(axis=0)
        out.update({f'{k}_{t}':float(v) for k,v in zip(['R','C','P_accounting','D'],occ)})
        out[f'OS_{t}']=float((paths['death']>t).mean())
        out[f'PFS_{t}']=float((paths['pfs']>t).mean())
    for t in config['onset_knots'][1:]:out[f'F_{t}']=float((paths['onset']<=t).mean())
    for k,v in zip(['RM_R','RM_C','RM_P_accounting','RM_D'],restricted_times(paths,h).mean(axis=0)):out[k]=float(v)
    r=paths['response'];dead=np.isfinite(paths['death'])
    out['documented_responders']=int(r.sum())
    out['response_deaths_by_60']=int((r&dead).sum())
    out['response_alive_fraction_60']=float((r&~dead).sum()/r.sum()) if r.any() else np.nan
    out['nonresponse_alive_fraction_60']=float((~r&~dead).sum()/(~r).sum())
    for t in config['landmarks']:out[f'DOR_latent_S_{t}']=float((paths['duration'][r]>t).mean()) if r.any() else np.nan
    out['measurable_alive_fraction_60']=float((paths['death'][paths['measurable']]>h).mean())
    return out


def patient_rows(paths,config,replicate_id,mechanism,seed_stream):
    h=config['horizon_months'];rm=restricted_times(paths,h)
    def value(x):return float(x) if np.isfinite(x) else None
    for i in range(len(rm)):
        r=bool(paths['response'][i]);u=paths['onset'][i];p=paths['pfs'][i];d=paths['death'][i]
        v=paths['duration'][i];end=paths['response_end'][i]
        yield dict(patient_id=f'SYN_R{replicate_id:04d}_P{i+1:04d}',replicate_id=replicate_id,
                   mechanism=mechanism,synthetic=True,seed_stream_id=seed_stream,
                   measurable_disease=bool(paths['measurable'][i]),response_documented=r,
                   t_response_start=value(u),
                   dor_duration_latent_up_to_60=value(v) if r else None,
                   dor_latent_duration_status=('event_within_duration_60' if np.isfinite(v) else 'duration_gt_60_not_generated') if r else 'not_applicable',
                   t_response_end_latent=value(end) if r else None,
                   t_pfs_event_within_horizon=value(p),t_P_entry_model=value(p),
                   t_death_within_horizon=value(d),t_progression_latent=None,
                   pfs_event_type='bookkeeping_failure' if np.isfinite(p) else 'not_observed_by_horizon',
                   t_censor_pfs=h,t_censor_os=h,
                   pfs_time_observed=float(min(p,h)),os_time_observed=float(min(d,h)),
                   pfs_event_observed=int(p<=h),death_event_observed=int(d<=h),
                   dor_censor_duration=float(h-u) if r else None,
                   dor_time_observed=float(min(v,h-u)) if r else None,
                   dor_event_observed=int(p<=h) if r else None,
                   response_months=float(rm[i,0]),control_months=float(rm[i,1]),
                   P_accounting_months=float(rm[i,2]),death_occupancy_months=float(rm[i,3]))


def km_at(times,events,queries):
    times=np.asarray(times);events=np.asarray(events,dtype=bool)
    event_times,counts=np.unique(times[events],return_counts=True)
    ordered=np.sort(times)
    at_risk=len(times)-np.searchsorted(ordered,event_times,side='left')
    product=np.cumprod(1-counts/at_risk)
    result={}
    for t in queries:
        if not len(times) or t>times.max():result[t]=None;continue
        index=np.searchsorted(event_times,t,side='right')-1
        result[t]=float(product[index]) if index>=0 else 1.
    return result
```
