## Supplementary material for "Synthetic Longitudinal Cohorts From Aggregate PACIFIC Data: Nonidentifiability and Conditional Uncertainty": COMPLETE_CODE: build_report.py

```
"""Build scientific figures and a Spanish report from frozen phase-4 outputs."""
import json,os
import numpy as np
from io_utils import ROOT,read,settings
os.environ.setdefault('MPLCONFIGDIR',str(ROOT/'.cache/matplotlib'))
os.environ.setdefault('XDG_CACHE_HOME',str(ROOT/'.cache'))
import matplotlib
matplotlib.use('Agg')
import matplotlib.pyplot as plt


def main():
 cfg,out,reports=settings();audit=json.loads((reports/'parameter_audit.json').read_text())
 structural=json.loads((reports/'structural_verification.json').read_text());nested=json.loads((reports/'nested_verification.json').read_text())
 independent=json.loads((reports/'independent_verification.json').read_text())
 var={r['metric']:r for r in read(out/'variance_decomposition.csv')}
 analytical={(r['scenario_id'],r['metric']):float(r['value']) for r in read(out/'structural_analytical.csv')}
 summaries=read(out/'structural_cohort_summary.csv');families=read(out/'parameter_family_summaries.csv')
 family={r['family']:r for r in families if r['conditioning']=='joint_certified' and r['metric']=='RM_R'}
 nested_rows=read(out/'nested_cohort_metrics.csv');fixed_rows=[r for r in read(out/'structural_cohort_metrics.csv') if r['scenario_id']=='baseline']
 partial=family['nested_jeffreys'];patient=np.array([float(r['RM_R']) for r in fixed_rows]);combined=np.array([float(r['RM_R']) for r in nested_rows])
 # Percentages describe variance under a fixed structure, not full scientific uncertainty.
 fig,axes=plt.subplots(1,2,figsize=(13,4.7),gridspec_kw={'width_ratios':[1,1.25]})
 keys=['RM_R','OS_60','PFS_60'];a=np.array([float(var[k]['patient_variance_percent']) for k in keys]);b=100-a
 axes[0].barh(range(3),a,color='#087f8c',label='Composición de pacientes')
 axes[0].barh(range(3),b,left=a,color='#d88b35',label='Parámetros parciales')
 for i,(x,y) in enumerate(zip(a,b)):
  axes[0].text(x/2,i,f'{x:.0f}%',ha='center',va='center',color='white')
  axes[0].text(x+y/2,i,f'{y:.0f}%',ha='center',va='center')
 axes[0].set(yticks=range(3),yticklabels=['Tiempo en respuesta','OS a 60 meses','PFS a 60 meses'],xlim=(0,100),xlabel='Porcentaje de varianza predictiva',title='Basal y familia principal condicionada')
 axes[0].invert_yaxis();axes[0].legend(loc='upper center',bbox_to_anchor=(.5,-.17),fontsize=8,ncol=1)
 rows=[(float(partial['median']),float(partial['P2_5']),float(partial['P97_5'])),
       (float(np.median(patient)),float(np.quantile(patient,.025)),float(np.quantile(patient,.975))),
       (float(np.median(combined)),float(np.quantile(combined,.025)),float(np.quantile(combined,.975)))]
 for i,(m,lo,hi) in enumerate(rows):axes[1].errorbar(m,i,xerr=[[m-lo],[hi-m]],fmt='o',capsize=4,color=['#d88b35','#087f8c','#714d9a'][i])
 axes[1].set(yticks=range(3),yticklabels=['Media poblacional:\nparámetros parciales','Media de cohorte:\nparámetros fijos','Media de cohorte:\nparámetros parciales'],xlabel='Tiempo medio en respuesta (meses)',title='Variables distintas; rangos no intercambiables',xlim=(7.5,13))
 axes[1].invert_yaxis();fig.suptitle('Incertidumbre condicional: sin asignar probabilidades a las estructuras',fontsize=12)
 fig.tight_layout(rect=(0,.06,1,.95))
 for ext in ['png','svg']:fig.savefig(reports/f'uncertainty_components.{ext}',dpi=175,bbox_inches='tight')
 plt.close(fig)
 fig,axes=plt.subplots(1,3,figsize=(14,4.7))
 order=['earliest_2','baseline','scheduled','onset_5','all_at_12']
 labels=['Todas en mes 2','Inicio basal','Visitas programadas','Inicio desde mes 5','Todas en mes 12']
 values=[analytical[s,'RM_R'] for s in order]
 axes[0].scatter(values,range(5),color='#087f8c')
 for i,x in enumerate(values):axes[0].text(x+.025,i,f'{x:.2f}',va='center',fontsize=8)
 axes[0].set(yticks=range(5),yticklabels=labels,xlim=(9.3,11.15),xlabel='Tiempo en respuesta (meses)',title='Inicio de respuesta supuesto')
 axes[0].invert_yaxis()
 ids=['eligibility_half','baseline','eligibility_double']
 axes[1].plot(range(3),[100*analytical[s,'PFS_M_60'] for s in ids],'o-',label='Medibles',color='#087f8c')
 axes[1].plot(range(3),[100*analytical[s,'PFS_U_60'] for s in ids],'o-',label='Fuera del denominador',color='#d88b35')
 axes[1].axhline(100*analytical['baseline','PFS_60'],ls='--',color='#555555',label='Total de la cohorte')
 axes[1].set(xticks=range(3),xticklabels=['0,5','1','2'],ylim=(0,60),xlabel='Multiplicador ξ del riesgo en C_U',ylabel='PFS a 60 meses (%)',title='Riesgo por elegibilidad supuesto')
 axes[1].legend(fontsize=7,loc='upper right')
 ids=['baseline','direct_death_25','direct_death_50'];x=[0,25,50]
 axes[2].plot(x,[100*analytical[s,'OS_60'] for s in ids],'o-',label='Vivos',color='#087f8c')
 axes[2].plot(x,[100*analytical[s,'D_60'] for s in ids],'o-',label='Muertes totales',color='#555555')
 axes[2].plot(x,[100*analytical[s,'direct_deaths_population'] for s in ids],'o-',label='Muertes directas asumidas',color='#d88b35')
 axes[2].axvline(100*structural['rho_cap'],ls=':',color='#999999')
 axes[2].set(xlim=(-2,55),ylim=(0,65),xlabel='Fracción ρ de muertes directas (%)',ylabel='Fracción esperada de la cohorte (%)',title='Vía de muerte no identificada')
 axes[2].legend(loc='lower right',fontsize=7)
 fig.suptitle('Sensibilidades estructurales elegidas, con parámetros puntuales',fontsize=12);fig.tight_layout(rect=(0,0,1,.95))
 for ext in ['png','svg']:fig.savefig(reports/f'structural_sensitivity.{ext}',dpi=175,bbox_inches='tight')
 plt.close(fig)
 n=lambda x,d=2:f'{float(x):.{d}f}'
 primary=next(r for r in audit['families'] if r['family']=='nested_jeffreys')
 frac=var['RM_R'];baseline_rm=analytical['baseline','RM_R']
 lines=['# Fase 4 — incertidumbre y no identificabilidad','',
 '14 de diciembre de 2026. **Análisis ejecutado y verificado, separado del preprint cerrado.**','',
 '## Hallazgos principales','',
 f'1. En la familia parcial principal y manteniendo el mecanismo basal, aproximadamente **{n(frac["patient_variance_percent"],1)}%** de la varianza predictiva del tiempo medio en respuesta corresponde a la composición de una cohorte de 476 y **{n(frac["parameter_variance_percent"],1)}%** a los parámetros. Esta división no incluye incertidumbre estructural ni representa toda la incertidumbre científica de PACIFIC.',
 f'2. Entre los supuestos de inicio elegidos, el tiempo en respuesta varía de **{n(min(values))} a {n(max(values))} meses**, con referencia basal continua {n(baseline_rm,4)}. Es una envolvente de escenarios, no un IC.',
 '3. El reparto entre muerte directa desde PF y muerte después de un primer evento PFS no está identificado por las curvas marginales. Se construyeron escenarios con ρ=0, 0,25 y 0,50 que conservan las mismas curvas analíticas OS/PFS. Estos valores son supuestos y no estimaciones de causas reales de muerte.',
 f'4. Los {primary["joint_certified"]} sorteos de la familia principal pasan la certificación del mecanismo conjunto basal. El comparador que solo exigía ocupaciones conserva **883 sorteos incompatibles por flujo**. No se ocultaron ni corrigieron esas incompatibilidades.',
 f'5. La compatibilidad puede cambiar con el supuesto estructural: ρ=0,50 es factible en el punto basal, pero solo en **{primary["joint_and_rho_0.5"]} de 3.000** sorteos principales. Ese recuento no estima una probabilidad clínica para ρ.','',
 '## Diseño: tres fuentes separadas','',
 '| Fuente | Experimento | Interpretación |','|---|---|---|',
 '| Composición de pacientes | Réplicas de 476 a parámetros fijos; 250 por estructura factible | Variación entre cohortes virtuales |',
 '| Parámetros | 15.000 sorteos archivados en cinco familias; diseño anidado principal de 200 sorteos × 20 cohortes | Incertidumbre parcial condicionada a la distribución y restricciones elegidas |',
 '| Estructura | 14 configuraciones; 11 factibles y 3 inviables | Sensibilidad a supuestos sin probabilidades asignadas |','',
 'Se utiliza Var(Y)=Eθ[Var(Y|θ)]+Varθ[E(Y|θ)]. La variación de pacientes se estima con 20 réplicas por sorteo; la componente paramétrica se calcula sobre la familia empírica principal completa de 3.000 sorteos certificados. Los 200 sorteos del experimento anidado se seleccionaron sin reemplazo antes de simular; ninguno se reemplazó. Las comprobaciones de medias y la identidad ANOVA pasan. No se sumó una varianza estructural: no existe una distribución justificada de probabilidades sobre las estructuras.','',
 '## Tiempo en respuesta: tres distribuciones diferentes','',
 '| Cantidad | P2,5–P97,5, meses | Qué describe |','|---|---:|---|',
 f'| Media poblacional, parámetros parciales | {n(partial["P2_5"])}–{n(partial["P97_5"])} | Distribución de la media del modelo al variar parámetros condicionados |',
 f'| Media de una cohorte de 476, parámetros fijos | {n(np.quantile(patient,.025))}–{n(np.quantile(patient,.975))} | Variación de cohortes a parámetros basales; 250 réplicas |',
 f'| Media de una cohorte de 476, parámetros parciales | {n(frac["nested_predictive_P2_5"])}–{n(frac["nested_predictive_P97_5"])} | Rango predictivo condicional del experimento anidado; 4.000 cohortes |','',
 'Estos rangos describen variables distintas y no son intercambiables. Ninguno se presenta como IC95% frecuentista ni como intervalo posterior calibrado. El rango predictivo combina variación de pacientes y la familia parcial de parámetros bajo el basal; no incorpora todos los supuestos estructurales. Sus colas dependen de la precisión finita de 200 sorteos y 4.000 cohortes. La referencia poblacional del preprint sigue alrededor de 10,16 meses; una media simulada de una cohorte no la sustituye.','',
 '![Componentes y rangos condicionales](uncertainty_components.png)','',
 'La componente de parámetros procede de landmarks OS/PFS muestreados independientemente en escala logit y de la ORR conjunta asumida. No se conoce la covarianza real de esos resúmenes; DOR permanece fija en el experimento paramétrico. Las cifras de varianza dependen de esa elección.','',
 '| Magnitud | Varianza por pacientes | Varianza por parámetros |','|---|---:|---:|']
 for key,label in [('RM_R','Tiempo en respuesta'),('OS_60','OS a 60 meses'),('PFS_60','PFS a 60 meses')]:
  lines.append(f'| {label} | {n(var[key]["patient_variance_percent"],1)}% | {n(var[key]["parameter_variance_percent"],1)}% |')
 lines += ['',
 '## Familias de parámetros y nueva factibilidad','',
 'Las cinco familias ya estaban condicionadas por las reglas de aceptación de la revisión. Esta fase vuelve a comprobar respuesta continua, ocupaciones, flujo residual y masa elegible mediante cotas por intervalos y refinamiento. Un fallo observado de una función no se confunde con una cota conservadora sin resolver. No quedaron casos sin resolver.','',
 '| Familia | Sorteos de entrada | Certificados conjuntos | Inviables | Rango parcial de RM respuesta tras certificar |','|---|---:|---:|---:|---:|']
 for row in audit['families']:
  fs=family[row['family']]
  lines.append(f'| {row["family"]} | {row["source_accepted"]} | {row["joint_certified"]} | {row["joint_infeasible"]} | {n(fs["P2_5"])}–{n(fs["P97_5"])} |')
 lines += ['',
 'Los 883 fallos del comparador de ocupaciones se conservan con identificador y motivo; no son nuevos pacientes ni evidencia clínica. Las otras cuatro familias conservan sus 3.000 sorteos bajo el mecanismo basal. Los 55 casos que precisaron refinamiento quedaron resueltos mediante cotas más ajustadas, sin modificar parámetros. Se exportan todos los estados de aceptación y las distribuciones antes y después del condicionamiento conjunto.','',
 '## Supuestos de inicio y dependencia DOR–inicio','',
 '| Escenario | RM respuesta continua, meses |','|---|---:|']
 for sid,label in [('baseline','Basal: inicio 2–12 y 12–24'),('onset_5','Inicio desde mes 5'),('all_at_12','Todas las respuestas en mes 12'),('earliest_2','Todas las respuestas en mes 2'),('scheduled','Respuestas en visitas supuestas'),('late_DOR_shorter','DOR más corta en quienes responden tarde'),('late_DOR_longer','DOR más larga en quienes responden tarde')]:
  lines.append(f'| {label} | {n(analytical[sid,"RM_R"],6)} |')
 lines += ['',
 'Los momentos de inicio no son tiempos publicados de primera respuesta. Las masas se construyen a partir de 126 y 132 respuestas, con anidamiento supuesto entre cortes. El escenario con todas las respuestas en mes 12 cambia el anclaje temporal, no el recuento maduro de entrada. Las entradas puntuales se implementan como saltos de masa elegible, nunca como una tasa infinita aproximada.','',
 'Las dos sensibilidades de DOR–inicio modifican las curvas condicionales temprana/tardía y conservan exactamente su mezcla marginal DOR publicada. Cambian R(t) y su área aun manteniendo F_R, OS/PFS y la DOR marginal. El efecto de ±0,024651 meses es pequeño en esta familia concreta, donde solo 6/132 de la masa se asigna al grupo tardío. No acota todas las dependencias posibles ni demuestra robustez general frente a dependencia DOR–inicio.','',
 'Los cálculos son continuos. El basal continuo da 10,157591 frente a 10,160894 del preprint en malla de extremo derecho. En los escenarios con átomos, la integración trapezoidal anterior añade aproximadamente media celda por la masa de respuesta: la diferencia es de 0,006933 meses. Estas diferencias numéricas se documentan; el preprint no se ha recalibrado ni modificado.','',
 '## Denominadores: cambio de estimando','',
 '| Estimando | RM respuesta continua, meses |','|---|---:|',
 '| Respuesta documentada por los 476 aleatorizados | 10,157591 |',
 '| Respuesta documentada por los 443 con enfermedad medible | 10,914252 |',
 '| Convención histórica de denominadores mezclados y ORR redondeada | 10,912721 |','',
 'El segundo valor es un resumen condicional del subgrupo medible: no es otra estimación de la media en los 476. El tercero se conserva solo como referencia histórica y no se genera como una cohorte compatible con 132 respuestas entre 476. Ninguna de estas operaciones establece ausencia biológica de respuesta en los otros 33 ni igualdad de supervivencia entre subgrupos.','',
 '## Elegibilidad y muerte directa','',
 'Se varía el riesgo de salida de C_U mediante ξ=0,5, 1 y 2, compensando el riesgo de C_M para conservar el flujo total. La respuesta se permite solo en C_M. Las curvas de subgrupo cambian mientras las marginales globales se conservan: el riesgo por elegibilidad es un supuesto, no una característica estimada de PACIFIC.','',
 '| ξ | PFS a 60 en medibles | PFS a 60 fuera del denominador medible | PFS global |','|---|---:|---:|---:|']
 for sid,xi in [('eligibility_half',.5),('baseline',1),('eligibility_double',2)]:
  lines.append(f'| {xi:g} | {n(100*analytical[sid,"PFS_M_60"])}% | {n(100*analytical[sid,"PFS_U_60"])}% | {n(100*analytical[sid,"PFS_60"])}% |')
 lines += ['',
 'La muerte directa se construye con un flujo ρ μ₀(t)P₀(t), ajustando la tasa de muerte desde P a (1−ρ)μ₀(t). La tasa PF→D es δ(t)=ρ μ₀(t)P₀(t)/PF₀(t); la tasa PF→P es λ₀(t)−δ(t). Esta construcción mantiene exactamente OS/PFS basales si las tasas siguen siendo no negativas. En el modelo de respuesta, la misma fracción instantánea de salida se enruta a muerte desde C o R; la muerte que termina una respuesta sigue siendo su evento DOR/PFS.','',
 f'Con parámetros puntuales, la mayor ρ admisible en esta familia es **{n(structural["rho_cap"],6)}**, con restricción activa justo después del mes 24. No es un límite clínico universal ni una estimación del porcentaje real de muertes sin progresión. La familia permite ρ=0, 0,25 y 0,50 con las mismas marginales. La invariancia de R en estas alternativas y en las de elegibilidad es una propiedad de la construcción, no una comprobación independiente de robustez.',
 '',
 '| ρ supuesto | Sorteos principales certificados también para esa vía de muerte |','|---|---:|']
 for rho in cfg['direct_death_fractions']:
  lines.append(f'| {rho:g} | {primary[f"joint_and_rho_{rho:g}"]} / 3.000 |')
 lines += ['',
 'El soporte de ρ depende de los parámetros. Filtrar por una vía de muerte añade condicionamiento y puede cambiar la distribución retenida; no se interpreta la fracción de sorteos admitidos como probabilidad clínica de esa vía. No se usa un nuevo conjunto de sorteos para ocultar el rechazo.','',
 '![Sensibilidades estructurales](structural_sensitivity.png)','',
 'La línea vertical del panel de muerte marca la cota de ρ para los parámetros puntuales dentro de esta familia. Las curvas y los porcentajes de subgrupo son resultados del modelo, no observaciones nuevas.','',
 '## Configuraciones inviables','',
 '| Configuración de estrés | Restricción que falla |','|---|---|',
 '| ρ=0,75 con parámetros puntuales | Requeriría un flujo PF→P negativo en parte del seguimiento |',
 '| Riesgo ξ=20 en C_U | El flujo solicitado por C_U excede el total y vuelve negativo el riesgo de C_M |',
 '| Todas las respuestas en el mes 48 | R≤PF se cumple, pero el flujo de fin de respuesta supera el flujo total PFS |','',
 'Las tres configuraciones están registradas y no se simulan como historias válidas. Son inviables bajo la construcción y los parámetros estudiados; no se declara que esos patrones sean clínicamente imposibles bajo cualquier modelo.','',
 '## Verificación y límites','',
 f'- **15.000 sorteos** comprobados de nuevo; calibración de sus tasas contrastada por exponenciales matriciales independientes. Error máximo de landmarks: {independent["max_calibration_error"]:.3g}.',
 '- **11 estructuras factibles**, cada una con 476.000 individuos de convergencia y 250 cohortes de 476: 506 controles de N grande y sus comprobaciones de medias pasan.',
 '- **200 sorteos × 20 cohortes**: 4.000 cohortes anidadas; selección reproducida, sin reemplazo de candidatos.',
 f'- **{independent["examples_read_and_verified"]} historias de ejemplo** auditadas por lectura, junto con 6.750 resúmenes de cohortes. Todos los historiales generados pasan invariantes durante la simulación; no se exportan millones de filas innecesarias.',
 '- **15 tests** pasan, incluyendo inversión DOR estable, átomos, cotas de flujo, mezcla DOR, identidad de varianza y una ODE independiente que conserva OS/PFS con muerte directa.',
 '- La censura es administrativa a 60 desde aleatorización. La comprobación de DOR a duración 60 usa un experimento latente auxiliar; no es una KM observable de una cohorte que empieza a responder desde mes 2.','',
 'El basal conserva su PFS a 60 meses de 30,8991% frente al 33,1% publicado. Los puntos 48/60 permanecen fuera del ajuste. La concordancia del simulador con las ecuaciones verifica software y construcción, no valida historias clínicas individuales.','',
 'Persisten la falta de IPD, la covarianza desconocida de resúmenes, la ausencia de IC DOR para propagar, la incertidumbre de inicio, las causas de PFS no identificadas, y la falta de un modelo verificado de visitas y censura real. Los nuevos escenarios se generan prospectivamente con relojes; los transportes retrospectivos de fase 3 siguen documentados como otra construcción con dependencia entre registros. No se generan efectos causales, predicción individual ni evidencia clínica adicional.','',
 '## Estado y siguiente entrega','',
 'La fase 4 queda ejecutada para las familias y sensibilidades declaradas. El preprint cerrado, su paquete de medRxiv y las fases 2–3 se han conservado. La fase 5 debe integrar métodos, resultados y límites en un informe o propuesta de segundo manuscrito, manteniendo separados el preprint basal y esta extensión. No se ha publicado ni enviado información fuera del espacio de trabajo.']
 (reports/'REPORT_ES.md').write_text('\n'.join(lines)+'\n')
 print('Built uncertainty figures and REPORT_ES.md')


if __name__=='__main__':main()
```
