## Supplementary material for "Synthetic Longitudinal Cohorts From Aggregate PACIFIC Data: Nonidentifiability and Conditional Uncertainty": COMPLETE_CODE: feasibility.py

```
"""Conservative interval certification, with separate failure and unresolved states."""
import numpy as np


def interval_bounds(model,step):
    nodes=np.unique(np.r_[np.arange(round(model.H/step)+1)*step,model.knots])
    lo,hi=nodes[:-1],nodes[1:];rl=np.zeros_like(lo);ru=rl.copy();eu=rl.copy()
    for a,b,q,c in model.segments:
        rl+=q*(model.conditional_A(np.maximum(0,lo-a),c)-model.conditional_A(np.maximum(0,hi-b),c))
        ru+=q*(model.conditional_A(np.maximum(0,hi-a),c)-model.conditional_A(np.maximum(0,lo-b),c))
        eu+=q*(model.conditional_S(np.maximum(0,lo-b),c)-model.conditional_S(np.maximum(0,hi-a),c))
    rl=np.maximum(rl,0.)
    for u,w,c in model.atoms:
        active=lo>=u;va=np.maximum(0,lo-u);vb=np.maximum(0,hi-u)
        rl+=w*model.conditional_S(vb,c)*active;ru+=w*model.conditional_S(va,c)*active
        sa=model.S(va);sb=model.S(vb)
        poly=lambda s:s*(1+c-2*c*s)
        maximum=np.maximum(poly(sa),poly(sb))
        if c>0:
            vertex=(1+c)/(4*c)
            maximum=np.where((sb<=vertex)&(vertex<=sa),np.maximum(maximum,poly(vertex)),maximum)
        mid=(va+vb)/2
        idx=np.minimum(np.searchsorted(model.dor_times,mid,side='right')-1,len(model.dor_hazards)-1)
        eu+=w*model.dor_hazards[idx]*maximum*active
    fl=model.PF(lo);fr=model.PF(hi)
    cl=fr-ru;cu=fl-rl;gl=model.lam((lo+hi)/2)*fr-eu
    with np.errstate(divide='ignore',invalid='ignore'):
        gamma_lower=np.maximum(gl,0)/cu
        integrated_left=np.r_[0,np.cumsum(gamma_lower*np.diff(nodes))[:-1]]
        unmeas_upper=model.unmeasurable*np.exp(-model.xi*integrated_left)
        cm_lower=cl-unmeas_upper
        eligibility_exit_factor_lower=1-model.xi*unmeas_upper/cl
    point_c=np.r_[model.C(nodes),model.C(nodes[1:],True)]
    point_g=np.r_[model.G(nodes),model.G(nodes[1:],True)]
    return dict(step=step,min_point_C=float(point_c.min()),min_point_G=float(point_g.min()),
                C_lower=float(cl.min()),G_lower=float(gl.min()),C_M_lower=float(cm_lower.min()),
                eligible_exit_factor_lower=float(eligibility_exit_factor_lower.min()))


def certify(model,steps,tolerance=1e-10):
    common=dict(rho_cap=model.direct_reference['rho_cap'])
    for step in steps:
        record={**common,**interval_bounds(model,step)}
        if record['min_point_C'] < -tolerance:return dict(record,status='infeasible',reason='negative_control_occupancy')
        if record['min_point_G'] < -tolerance:return dict(record,status='infeasible',reason='negative_residual_PFS_exit_flow')
        if model.xi*model.unmeasurable>1+tolerance:
            return dict(record,status='infeasible',reason='negative_eligible_exit_at_origin')
        if model.rho>record['rho_cap']+tolerance:
            return dict(record,status='infeasible',reason='direct_death_fraction_exceeds_support_cap')
        if min(record[k] for k in ['C_lower','G_lower','C_M_lower','eligible_exit_factor_lower'])>tolerance:
            return dict(record,status='certified',reason='positive_full_support_bounds')
    return dict(record,status='unresolved',reason='conservative_bounds_not_resolved_at_maximum_refinement')
```
