## Supplementary material for "Synthetic Longitudinal Cohorts From Aggregate PACIFIC Data: Nonidentifiability and Conditional Uncertainty": COMPLETE_CODE: io_utils.py

```
import csv
import json
from pathlib import Path
ROOT=Path(__file__).resolve().parents[1]


def read(path):
    with path.open() as f:return list(csv.DictReader(f))


def write(path,rows):
    rows=list(rows)
    if not rows:raise ValueError('Refusing an undocumented empty table')
    fields=list(dict.fromkeys(k for r in rows for k in r))
    with path.open('w',newline='') as f:
        w=csv.DictWriter(f,fieldnames=fields);w.writeheader();w.writerows(rows)


def settings():
    config=json.loads((ROOT/'configs/phase4.json').read_text())
    return config,ROOT/'outputs'/config['run_id'],ROOT/'reports'/config['run_id']
```
