## Supplementary material for "Synthetic Longitudinal Cohorts From Aggregate PACIFIC Data: Nonidentifiability and Conditional Uncertainty": COMPLETE_CODE: joint_scenarios.py

```
"""Prospective sensitivity generators; no retrospective death matching."""
import numpy as np
import survival_engine as survival
from scenario_model import baseline_states


def inverse(e,t,h):return np.where(e<=h[-1],np.interp(e,h,t),np.inf)


def simulate(n,rng,model,clocks):
    if n%476:raise ValueError('N must preserve 443/476 eligibility')
    eligible=np.zeros(n,dtype=bool);eligible[:n*443//476]=True;rng.shuffle(eligible)
    budget=rng.exponential(size=n)
    first=np.where(eligible,inverse(budget,clocks['M_times'],clocks['K_M']),
                   inverse(budget,clocks['grid'],clocks['H_U']))
    r=np.zeros(n,dtype=bool);at_atom=np.zeros(n,dtype=bool)
    for u,a,b in clocks['jumps']:
        hit=eligible&(budget>a)&(budget<=b)
        if not np.all(first[hit]==u):raise ValueError('Atomic inversion lost response time')
        r[hit]=True;at_atom[hit]=True
    utype=rng.random(n)
    idx=np.flatnonzero(eligible&np.isfinite(first)&~at_atom)
    t=first[idx];hg=np.interp(t,clocks['grid'],clocks['H_gamma'])
    cu=model.unmeasurable*np.exp(-model.xi*hg);cm=model.C(t)-cu
    gamma_m=(model.G(t)-model.xi*model.gamma(t)*cu)/cm
    alpha=model.f(t)/cm
    if np.min(gamma_m,initial=0)<-1e-10:raise ValueError('Negative eligible hazard')
    r[idx]=utype[idx]<alpha/(alpha+gamma_m)
    onset=np.where(r,first,np.inf)
    duration=model.sample_duration(rng.exponential(size=n),model.onset_c(onset))
    duration=np.where(r,duration,np.inf);end=onset+duration
    p=np.where(r,end,first);p=np.where(p<=model.H,p,np.inf)
    routing=rng.random(n);direct=np.zeros(n,dtype=bool);valid=np.isfinite(p)
    k=model.kappa(p[valid])
    if np.any(k<-1e-10) or np.any(k>1+1e-10):raise ValueError('Direct-death probability outside support')
    direct[valid]=routing[valid]<k
    modified=[dict(row,mu=(1-model.rho)*row['mu']) for row in model.rates]
    death=survival.event_times(p,rng.exponential(size=n),modified,'mu',model.H)
    death=np.where(direct,p,death)
    paths=dict(eligible=eligible,response=r,onset=onset,duration=duration,end=end,pfs=p,death=death,direct=direct)
    validate(paths,model)
    return paths


def times(paths,h=60):
    alive=np.minimum(paths['death'],h);pf=np.minimum(paths['pfs'],h)
    r=np.zeros(len(pf));take=paths['response']
    r[take]=np.minimum(paths['duration'][take],h-paths['onset'][take])
    return np.column_stack([r,pf-r,alive-pf,h-alive])


def validate(p,model):
    r=p['response'];u=p['onset'];v=p['duration'];f=p['pfs'];d=p['death']
    if p['eligible'].sum()!=len(r)*443//476 or np.any(r&~p['eligible']):raise ValueError('Eligibility mismatch')
    if np.any(np.isnan(f)) or np.any(np.isnan(d)) or np.any(d<f):raise ValueError('Event order invalid')
    if not np.array_equal(np.isfinite(u),r):raise ValueError('Wrong onset')
    if np.any(r&(u>=f)):raise ValueError('Response must precede its ending event')
    observed=r&np.isfinite(f)
    if not np.allclose(f[observed],(u+v)[observed],atol=1e-12,rtol=0):raise ValueError('DOR does not end at first PFS event')
    if np.any(p['direct']&(~np.isfinite(f))) or np.any(d[p['direct']]!=f[p['direct']]):raise ValueError('Direct death is not the first PFS event')
    areas=times(p,model.H)
    if np.min(areas)<-1e-12 or not np.allclose(areas.sum(axis=1),model.H,atol=1e-10,rtol=0):raise ValueError('Invalid occupancy time')


def occupancy(paths,t):
    pf=paths['pfs']>t;d=paths['death']<=t;r=(paths['onset']<=t)&(paths['end']>t)
    return np.column_stack([r,pf&~r,~pf&~d,d])


def individual(paths,key):
    if key.startswith('RM_'):return times(paths)[:,['RM_R','RM_C','RM_P','RM_D'].index(key)]
    if key=='direct_deaths_population':return paths['direct']
    if key in ['OS_M_60','OS_U_60']:
        group=paths['eligible'] if key=='OS_M_60' else ~paths['eligible'];return paths['death'][group]>60
    if key in ['PFS_M_60','PFS_U_60']:
        group=paths['eligible'] if key=='PFS_M_60' else ~paths['eligible'];return paths['pfs'][group]>60
    prefix,t=key.rsplit('_',1);t=float(t)
    if prefix=='F':return paths['onset']<=t
    if prefix=='DOR_S':return paths['duration'][paths['response']]>t
    if prefix=='OS':return paths['death']>t
    if prefix=='PFS':return paths['pfs']>t
    return occupancy(paths,t)[:,['R','C','P','D'].index(prefix)]


def metrics(paths,keys):return {key:float(individual(paths,key).mean()) for key in keys}


def reference(model,landmarks):
    out={}
    for t in landmarks:
        f,p,d=baseline_states(model.rates,float(t));r=float(model.R(t))
        out.update({f'{key}_{t}':float(v) for key,v in zip(['R','C','P','D','OS','PFS'],[r,f-r,p,d,f+p,f])})
        out[f'DOR_S_{t}']=float(model.S(t))
    for t in [12,24]:out[f'F_{t}']=float(model.F(t))
    _,areas=survival.analytical(model.rates,60);rm=model.restricted_R()
    out.update(RM_R=rm,RM_C=float(areas[0]-rm),RM_P=float(areas[1]),RM_D=float(areas[2]))
    out['direct_deaths_population']=model.rho*float(baseline_states(model.rates,60)[2])
    return out


def patient_rows(paths,model,replicate_id):
    rm=times(paths,model.H)
    finite=lambda x:float(x) if np.isfinite(x) else None
    for i in range(len(rm)):
        r=bool(paths['response'][i]);u=paths['onset'][i];v=paths['duration'][i];p=paths['pfs'][i];d=paths['death'][i]
        direct=bool(paths['direct'][i])
        yield dict(scenario_id=model.id,replicate_id=replicate_id,patient_id=f'SYN_R{replicate_id:04d}_P{i+1:04d}',
                   synthetic=True,measurable_disease=bool(paths['eligible'][i]),response_documented=r,
                   t_response_start=finite(u),dor_duration_latent_up_to_60=finite(v) if r else None,
                   t_response_end_latent=finite(u+v) if r else None,
                   pfs_time_within_horizon=finite(p),death_time_within_horizon=finite(d),
                   direct_death_assumed=direct,
                   pfs_cause_assumed=('direct_death' if direct else 'nondeath_PFS_failure') if np.isfinite(p) else 'not_observed',
                   t_progression_observed=None,clinical_cause_identified=False,
                   pfs_time_observed=float(min(p,60)),os_time_observed=float(min(d,60)),
                   pfs_event_observed=int(p<=60),death_event_observed=int(d<=60),
                   dor_time_observed=float(min(v,60-u)) if r else None,
                   dor_event_observed=int(p<=60) if r else None,
                   R_months=float(rm[i,0]),C_months=float(rm[i,1]),P_months=float(rm[i,2]),D_months=float(rm[i,3]))
```
