## Supplementary material for "Synthetic Longitudinal Cohorts From Aggregate PACIFIC Data: Nonidentifiability and Conditional Uncertainty": COMPLETE_CODE: parameter_audit.py

```
"""Audit all archived draws; input acceptance is not joint-model acceptance."""
import csv
import math
import numpy as np
from scipy.linalg import expm
from scenario_model import ScenarioModel, direct_cap
from feasibility import certify


def rates_for(row):
    return [dict(start=float(a),end=float(b),**{'lambda':float(row[f'lambda_{j}']),'mu':float(row[f'mu_{j}'])})
            for j,(a,b) in enumerate([(0,12),(12,24),(24,math.inf)],1)]


def phi(rate,dt):
    rate=np.asarray(rate);out=np.full_like(rate,float(dt))
    np.divide(-np.expm1(-rate*dt),rate,out=out,where=rate!=0)
    return out


def exact_areas(rows,horizon=60):
    n=len(rows);f=np.ones(n);p=np.zeros(n);areas=np.zeros((n,3))
    for j,dt in enumerate([12.,12.,float(horizon-24)],1):
        lam=np.array([float(r[f'lambda_{j}']) for r in rows]);mu=np.array([float(r[f'mu_{j}']) for r in rows])
        af=f*phi(lam,dt);delta=mu-lam
        with np.errstate(divide='ignore',invalid='ignore'):
            ap=p*phi(mu,dt)+f*lam*(phi(lam,dt)-phi(mu,dt))/delta
        close=np.abs(delta)<1e-7
        for i in np.flatnonzero(close):
            q=np.array([[-lam[i],lam[i],0],[0,-mu[i],mu[i]],[0,0,0.]])
            aug=np.zeros((6,6));aug[:3,:3]=q;aug[:3,3:]=np.eye(3)
            ap[i]=np.array([f[i],p[i],1-f[i]-p[i]])@expm(aug*dt)[:3,4]
        areas[:,0]+=af;areas[:,1]+=ap;areas[:,2]+=dt-af-ap
        with np.errstate(divide='ignore',invalid='ignore'):
            newp=p*np.exp(-mu*dt)+f*lam*np.exp(-lam*dt)*(-np.expm1(-delta*dt))/delta
        for i in np.flatnonzero(close):
            q=np.array([[-lam[i],lam[i],0],[0,-mu[i],mu[i]],[0,0,0.]])
            newp[i]=(np.array([f[i],p[i],1-f[i]-p[i]])@expm(q*dt))[1]
        f=f*np.exp(-lam*dt);p=newp
    return areas,(f,p)


def audit_family(rows,template,response_file,config):
    step=config['initial_audit_step'];tol=config['feasibility_tolerance']
    grid=np.arange(round(60/step)+1)*step;lo=grid[:-1];hi=grid[1:]
    # Basis functions are for probabilities a and d=b-a, not rounded counts.
    base=template
    rnode=np.array([(base.A(np.maximum(0,grid-a))-base.A(np.maximum(0,grid-b)))/(b-a) for a,b in [(2,12),(12,24)]])
    enode=np.array([(base.S(np.maximum(0,grid-b))-base.S(np.maximum(0,grid-a)))/(b-a) for a,b in [(2,12),(12,24)]])
    rlo=np.array([(base.A(np.maximum(0,lo-a))-base.A(np.maximum(0,hi-b)))/(b-a) for a,b in [(2,12),(12,24)]])
    rup=np.array([(base.A(np.maximum(0,hi-a))-base.A(np.maximum(0,lo-b)))/(b-a) for a,b in [(2,12),(12,24)]])
    eup=np.array([(base.S(np.maximum(0,lo-b))-base.S(np.maximum(0,hi-a)))/(b-a) for a,b in [(2,12),(12,24)]])
    times=np.array([np.minimum(grid,12),np.maximum(0,np.minimum(grid-12,12)),np.maximum(0,grid-24)])
    interval_index=np.searchsorted([0,12,24],(lo+hi)/2,side='right')-1
    node_index=np.searchsorted([0,12,24],grid,side='right')-1
    result=[]
    for offset in range(0,len(rows),128):
        batch=rows[offset:offset+128]
        lams=np.array([[float(r[f'lambda_{j}']) for j in [1,2,3]] for r in batch])
        a=np.array([float(r['orr_initial_ITT']) for r in batch]);d=np.array([float(r['orr_mature_ITT']) for r in batch])-a
        weights=np.column_stack([a,d]);pf=np.exp(-(lams@times))
        rn=weights@rnode;en=weights@enode;cnode=pf-rn;gnode=lams[:,node_index]*pf-en
        # Add left calendar limits at the two rate changes.
        left_values=[]
        for j,t in enumerate([12,24]):
            ix=round(t/step);left_values.append(lams[:,j]*pf[:,ix]-en[:,ix])
        minc=cnode.min(axis=1);ming=np.minimum(gnode.min(axis=1),np.min(left_values,axis=0))
        cl=pf[:,1:]-weights@rup;cu=pf[:,:-1]-np.maximum(weights@rlo,0)
        gl=lams[:,interval_index]*pf[:,1:]-weights@eup
        with np.errstate(divide='ignore',invalid='ignore',over='ignore'):
            hgl=np.c_[np.zeros(len(batch)),np.cumsum(np.maximum(gl,0)/cu*step,axis=1)[:,:-1]]
            cm=cl-(33/476)*np.exp(-hgl)
        for i,row in enumerate(batch):
            record=dict(family=row['family'],draw=int(row['draw']),source_attempt=int(row['attempt']),
                        step=step,min_point_C=float(minc[i]),min_point_G=float(ming[i]),
                        C_lower=float(cl[i].min()),G_lower=float(gl[i].min()),C_M_lower=float(cm[i].min()))
            if minc[i]<-tol:record.update(status='infeasible',reason='negative_control_occupancy')
            elif ming[i]<-tol:record.update(status='infeasible',reason='negative_residual_PFS_exit_flow')
            elif min(record[k] for k in ['C_lower','G_lower','C_M_lower'])>tol:
                record.update(status='certified',reason='positive_full_support_bounds')
            else:
                model=ScenarioModel(rates_for(row),response_file,config,{'id':'parameter_primary','timing':'primary'},
                                    (float(row['orr_initial_ITT']),float(row['orr_mature_ITT'])))
                refined=certify(model,config['refinement_audit_steps'],tol)
                record.update(refined)
            cap=direct_cap(rates_for(row));record.update(cap)
            for rho in config['direct_death_fractions']:
                record[f'rho_{rho:g}_compatible']=rho<=record['rho_cap']+tol
            result.append(record)
    return result
```
