## Supplementary material for "Synthetic Longitudinal Cohorts From Aggregate PACIFIC Data: Nonidentifiability and Conditional Uncertainty": COMPLETE_CODE: response_model.py

```
"""Continuous response-onset reference and conservative feasibility bounds."""
from __future__ import annotations
import csv
import numpy as np
from scipy.integrate import quad, solve_ivp
import survival_engine as survival


class ResponseModel:
    def __init__(self, rates, response_csv, config):
        self.rates = rates
        self.config = config
        self.H = float(config['horizon_months'])
        self.m = config['measurable_n']/config['cohort_n']
        self.unmeasurable = 1-self.m
        self.a = config['initial_response_count_anchor']/config['cohort_n']
        self.b = config['mature_response_count_anchor']/config['cohort_n']
        onset0, onset1, onset2 = config['onset_knots']
        self.windows = [(onset0,onset1,self.a/(onset1-onset0)),
                        (onset1,onset2,(self.b-self.a)/(onset2-onset1))]
        with response_csv.open() as f:
            rows=list(csv.DictReader(f))
        dor=[r for r in rows if r['measure']=='DOR_survival']
        self.dor_times=np.array([float(r['time_months']) for r in dor])
        self.dor_values=np.array([float(r['value']) for r in dor])
        self.dor_hazards=-np.diff(np.log(self.dor_values))/np.diff(self.dor_times)
        if not (0 < self.a <= self.b < self.m < 1) or np.any(self.dor_hazards<=0):
            raise ValueError('Invalid response specification')
        # All calendar knots where convolution or survival formula changes.
        self.knots=sorted({0.,self.H,*[float(r['start']) for r in rates if r['start']<self.H],
                           *[float(x) for x in config['onset_knots'] if x<self.H],
                           *[float(u+d) for u in config['onset_knots'] for d in self.dor_times if 0<u+d<self.H]})

    def S(self,v):
        v=np.asarray(v,dtype=float)
        if np.any(v<0) or np.any(v>self.dor_times[-1]+1e-10):
            raise ValueError('DOR requested outside specified duration support')
        idx=np.minimum(np.searchsorted(self.dor_times,v,side='right')-1,len(self.dor_hazards)-1)
        return self.dor_values[idx]*np.exp(-self.dor_hazards[idx]*(v-self.dor_times[idx]))

    def A(self,v):
        """Integral of DOR survival from duration 0 to v."""
        v=np.asarray(v,dtype=float)
        result=np.zeros_like(v)
        for i,h in enumerate(self.dor_hazards):
            dt=np.maximum(0,np.minimum(v,self.dor_times[i+1])-self.dor_times[i])
            result+=self.dor_values[i]*(-np.expm1(-h*dt))/h
        return result

    def PF(self,t):
        t=np.asarray(t,dtype=float); hazard=np.zeros_like(t)
        for row in self.rates:
            hazard+=row['lambda']*np.maximum(0,np.minimum(t,row['end'])-row['start'])
        return np.exp(-hazard)

    def lam(self,t):
        t=np.asarray(t,dtype=float)
        idx=np.searchsorted([r['start'] for r in self.rates],t,side='right')-1
        return np.array([r['lambda'] for r in self.rates])[idx]

    def f(self,t):
        t=np.asarray(t,dtype=float); out=np.zeros_like(t)
        for lo,hi,rate in self.windows:out+=rate*((t>=lo)&(t<hi))
        return out

    def F(self,t):
        t=np.asarray(t,dtype=float)
        return sum(rate*np.maximum(0,np.minimum(t,hi)-lo) for lo,hi,rate in self.windows)

    def R(self,t):
        t=np.asarray(t,dtype=float); out=np.zeros_like(t)
        for lo,hi,rate in self.windows:
            out+=rate*(self.A(np.maximum(0,t-lo))-self.A(np.maximum(0,t-hi)))
        return out

    def E(self,t):
        t=np.asarray(t,dtype=float); out=np.zeros_like(t)
        for lo,hi,rate in self.windows:
            term=rate*(self.S(np.maximum(0,t-hi))-self.S(np.maximum(0,t-lo)))
            out+=np.where(t>lo,term,0.)
        return out

    def C(self,t):return self.PF(t)-self.R(t)

    def gamma(self,t):return (self.lam(t)*self.PF(t)-self.E(t))/self.C(t)

    def feasibility_bounds(self,step=1.):
        """Conservative interval bounds, not a grid-only positivity check.

        R(t) <= a*S(max(0,t-12))+(b-a)*S(max(0,t-24));
        E(t) <= max(h_DOR)*R(t). PF is decreasing and lambda constant
        inside each interval. C_U <= U0 when gamma>=0, hence C_M>=C-U0.
        """
        nodes=sorted(set(np.arange(0,self.H,step)).union(self.knots).union({self.H}))
        bounds=[]
        end1,end2=self.config['onset_knots'][1:]
        for lo,hi in zip(nodes,nodes[1:]):
            r_upper=float(self.a*self.S(max(0,lo-end1))+(self.b-self.a)*self.S(max(0,lo-end2)))
            pf_lower=float(self.PF(hi)); c_lower=pf_lower-r_upper
            g_lower=float(self.lam((lo+hi)/2))*pf_lower-float(self.dor_hazards.max())*r_upper
            bounds.append(dict(start=float(lo),stop=float(hi),R_upper=r_upper,PF_lower=pf_lower,
                               C_lower=c_lower,G_C_lower=g_lower,C_M_lower=c_lower-self.unmeasurable))
        if min(min(r[k] for r in bounds) for k in ['C_lower','G_C_lower','C_M_lower']) <= 1e-10:
            raise ValueError('Conservative full-support feasibility certificate failed')
        return bounds

    def clocks(self,step):
        """Integrate gamma on smooth intervals; invert on a recorded fine grid."""
        self.feasibility_bounds()
        grid=np.unique(np.r_[np.arange(round(self.H/step)+1)*step,self.knots])
        hg=np.empty(len(grid)); start_value=0.
        for lo,hi in zip(self.knots,self.knots[1:]):
            sol=solve_ivp(lambda t,y:[float(self.gamma(t))],(lo,hi),[start_value],
                          rtol=2e-11,atol=2e-12,dense_output=True,max_step=.2)
            if not sol.success:raise RuntimeError(sol.message)
            indices=(grid>=lo)&(grid<=hi)
            hg[indices]=sol.sol(grid[indices])[0]
            start_value=float(sol.y[0,-1])
        cu=self.unmeasurable*np.exp(-hg); cm=self.C(grid)-cu
        km=-np.log(cm/self.m)
        if np.min(cm)<=0 or np.any(np.diff(hg)<=0) or np.any(np.diff(km)<=0):
            raise ValueError('Invalid competing-risk cumulative clocks')
        return dict(grid=grid,H_gamma=hg,K_M=km,C_U=cu,C_M=cm)

    def restricted_R(self):
        return sum(quad(lambda t:float(self.R(t)),lo,hi,epsabs=2e-11)[0]
                   for lo,hi in zip(self.knots,self.knots[1:]))
```
