## Supplementary material for "Synthetic Longitudinal Cohorts From Aggregate PACIFIC Data: Nonidentifiability and Conditional Uncertainty": COMPLETE_CODE: run_nested.py

```
"""Nested parameter/patient experiment; no probability is assigned to structures."""
import json
import numpy as np
from scipy.stats import norm
from scipy.integrate import quad
import survival_engine as survival
from scenario_model import ScenarioModel
from parameter_audit import rates_for
import joint_scenarios as joint
from io_utils import ROOT,read,write,settings


def main():
    cfg,out,reports=settings();family=cfg['primary_parameter_family']
    rows=read(ROOT/f'data/parameter_draws/draws_{family}.csv');lookup={int(r['draw']):r for r in rows}
    audit={int(r['draw']):r for r in read(out/f'audit_{family}.csv')}
    estimates={int(r['draw']):r for r in read(out/'parameter_estimands_all.csv') if r['family']==family}
    parent=np.random.SeedSequence([cfg['master_seed'],2]);selection_seed,patient_seed=parent.spawn(2)
    selected=np.sort(np.random.default_rng(selection_seed).choice(np.array(sorted(lookup)),cfg['parameter_outer_candidates'],replace=False))
    outer_seeds=patient_seed.spawn(len(selected));plan=[];metrics=[];truths=[];streams=[]
    keys=['RM_R','RM_C','RM_P','RM_D','OS_60','PFS_60','R_60','F_24']
    for candidate,(draw_id,seed) in enumerate(zip(selected,outer_seeds),1):
        draw_id=int(draw_id);row=lookup[draw_id];status=audit[draw_id]['status']
        entry=dict(candidate=candidate,family=family,draw=draw_id,source_attempt=int(row['attempt']),joint_status=status,
                   numerical_status='not_run',spawn_key='.'.join(map(str,seed.spawn_key)))
        if status!='certified':plan.append(entry);continue
        model=ScenarioModel(rates_for(row),ROOT/'data/response_landmarks.csv',cfg,{'id':f'parameter_draw_{draw_id}','timing':'primary'},
                            (float(row['orr_initial_ITT']),float(row['orr_mature_ITT'])))
        try:clocks=model.clocks(cfg['inverse_grid_step'])
        except ValueError as exc:
            entry.update(numerical_status='unresolved_clock_failure',numerical_reason=str(exc));plan.append(entry);continue
        truth={k:float(estimates[draw_id][k]) for k in keys if k in estimates[draw_id]}
        truth.update(R_60=float(model.R(60)),F_24=model.b)
        truths.append(dict(family=family,draw=draw_id,**truth))
        inner_seeds=seed.spawn(cfg['parameter_inner_replicates'])
        for rep,rs in enumerate(inner_seeds,1):
            paths=joint.simulate(476,np.random.default_rng(rs),model,clocks)
            metrics.append(dict(family=family,draw=draw_id,inner_replicate=rep,**joint.metrics(paths,keys)))
            streams.append(dict(draw=draw_id,replicate=rep,spawn_key=list(rs.spawn_key)))
            if candidate==1 and rep==1:
                write(out/'example_476_parameter_draw.csv',
                      [dict(r,parameter_family=family,parameter_draw_id=draw_id) for r in joint.patient_rows(paths,model,rep)])
        entry.update(numerical_status='simulated');plan.append(entry)
        if candidate%20==0:print(f'Nested experiment: {candidate}/{len(selected)} candidates',flush=True)
    write(out/'nested_candidate_plan.csv',plan);write(out/'nested_cohort_metrics.csv',metrics);write(out/'nested_analytic_truth.csv',truths)
    (out/'nested_seed_streams.json').write_text(json.dumps(streams,indent=2))
    complete=all(r['numerical_status']=='simulated' for r in plan)
    template=ScenarioModel(survival.load_rates(ROOT/'data/rates.csv'),ROOT/'data/response_landmarks.csv',cfg,{'id':'baseline','timing':'primary'})
    r60coeff=[float((template.A(60-lo)-template.A(60-hi))/(hi-lo)) for lo,hi in [(2,12),(12,24)]]
    certified=[r for r in rows if audit[int(r['draw'])]['status']=='certified']
    decomposition=[];mean_checks=[];anova=[];m=len(truths);k=cfg['parameter_inner_replicates']
    z=float(norm.ppf(1-cfg['familywise_mc_alpha']/(2*len(keys))))
    for key in keys:
        values=np.array([[r[key] for r in metrics if r['draw']==t['draw']] for t in truths])
        centers=np.array([t[key] for t in truths]);within_groups=values.var(axis=1,ddof=1)
        within=float(within_groups.mean())
        if complete:
            parameter_means=[]
            for row in certified:
                draw=int(row['draw']);a=float(row['orr_initial_ITT']);b=float(row['orr_mature_ITT'])
                if key=='R_60':parameter_means.append(a*r60coeff[0]+(b-a)*r60coeff[1])
                elif key=='F_24':parameter_means.append(b)
                else:parameter_means.append(float(estimates[draw][key]))
            target='all_joint_certified_primary_draws'
        else:parameter_means=centers;target='selected_joint_and_numerically_resolved_subset_only'
        between=float(np.var(parameter_means,ddof=0));total=within+between
        decomposition.append(dict(metric=key,parameter_population=target,parameter_n=len(parameter_means),outer_simulated=m,inner_replicates=k,
                                  patient_variance=within,patient_variance_estimate_MC_SE=float(within_groups.std(ddof=1)/np.sqrt(m)),
                                  parameter_variance=between,total_predictive_variance=total,
                                  patient_SD=float(np.sqrt(within)),parameter_SD=float(np.sqrt(between)),predictive_SD=float(np.sqrt(total)),
                                  patient_variance_percent=100*within/total,parameter_variance_percent=100*between/total,
                                  nested_predictive_P2_5=float(np.quantile(values,.025)),nested_predictive_P97_5=float(np.quantile(values,.975)),
                                  interval_type='conditional_predictive_range_not_confidence_interval'))
        residual=float((values.mean(axis=1)-centers).mean())
        se=float(np.sqrt(within_groups.sum()/k)/m)
        mean_checks.append(dict(metric=key,mean_simulation_minus_analytic=residual,MC_SE=se,
                               Bonferroni_z=z,passed=bool(abs(residual)<=z*se)))
        grand=values.mean();ssw=float(np.sum((values-values.mean(axis=1,keepdims=True))**2))
        ssb=float(k*np.sum((values.mean(axis=1)-grand)**2));sst=float(np.sum((values-grand)**2))
        anova.append(dict(metric=key,SS_within=ssw,SS_between=ssb,SS_total=sst,
                          identity_error=abs(ssw+ssb-sst),passed=abs(ssw+ssb-sst)<1e-8*max(1,sst)))
    write(out/'variance_decomposition.csv',decomposition);write(out/'nested_mean_checks.csv',mean_checks)
    write(out/'nested_ANOVA_identity.csv',anova)
    report=dict(candidate_draws=len(selected),simulated_draws=m,inner_cohorts=len(metrics),
                all_candidates_simulated=complete,all_mean_checks_passed=all(r['passed'] for r in mean_checks),
                all_ANOVA_identities_passed=all(r['passed'] for r in anova),
                failed_candidates_not_replaced=True,structural_distribution_assigned=False,
                decomposition_scope='Empirical primary parameter family conditional on source and joint feasibility; fixed baseline structure',
                variance_law='Var(Y)=E_theta Var(Y|theta)+Var_theta E(Y|theta)',
                parameter_ranges_are_not_confidence_or_calibrated_posterior_intervals=True)
    (reports/'nested_verification.json').write_text(json.dumps(report,indent=2))
    if not report['all_mean_checks_passed'] or not report['all_ANOVA_identities_passed']:raise RuntimeError('Nested experiment verification failed')
    print(json.dumps(report,indent=2),flush=True)


if __name__=='__main__':main()
```
