## Supplementary material for "Synthetic Longitudinal Cohorts From Aggregate PACIFIC Data: Nonidentifiability and Conditional Uncertainty": COMPLETE_CODE: run_parameter_audit.py

```
"""Deterministic re-audit of all five archived partial-uncertainty families."""
import hashlib
import json
from collections import Counter
import numpy as np
from scipy.integrate import quad
import survival_engine as survival
from scenario_model import ScenarioModel
from parameter_audit import audit_family,exact_areas
from io_utils import ROOT,read,write,settings


def main():
    config,out,reports=settings();out.mkdir(parents=True,exist_ok=True);reports.mkdir(parents=True,exist_ok=True)
    for r in json.loads((ROOT/'data/PROVENANCE.json').read_text()):
        assert hashlib.sha256((ROOT/r['local_file']).read_bytes()).hexdigest()==r['sha256']
    model=ScenarioModel(survival.load_rates(ROOT/'data/rates.csv'),ROOT/'data/response_landmarks.csv',config,{'id':'baseline','timing':'primary'})
    coefficients=[quad(lambda u:float(model.A(60-u)),lo,hi,epsabs=1e-10)[0]/(hi-lo) for lo,hi in [(2,12),(12,24)]]
    combined=[];areas_rows=[];family_summaries=[];diagnostics=[]
    for family in config['families']:
        rows=read(ROOT/f'data/parameter_draws/draws_{family}.csv')
        audit=audit_family(rows,model,ROOT/'data/response_landmarks.csv',config)
        write(out/f'audit_{family}.csv',audit);combined.extend(audit)
        areas,(pf,p)=exact_areas(rows)
        a=np.array([float(r['orr_initial_ITT']) for r in rows]);b=np.array([float(r['orr_mature_ITT']) for r in rows])
        rm_r=a*coefficients[0]+(b-a)*coefficients[1]
        matrix=np.column_stack([rm_r,areas[:,0]-rm_r,areas[:,1],areas[:,2],pf+p,pf,
                                np.array([r['rho_cap'] for r in audit])])
        keys=['RM_R','RM_C','RM_P','RM_D','OS_60','PFS_60','rho_cap']
        for i,row in enumerate(rows):
            areas_rows.append(dict(family=family,draw=int(row['draw']),joint_status=audit[i]['status'],
                                   **{k:float(v) for k,v in zip(keys,matrix[i])}))
        accepted=np.array([r['status']=='certified' for r in audit])
        for filtername,take in [('source_accepted',np.ones(len(rows),dtype=bool)),('joint_certified',accepted)]:
            if not take.any():continue
            for j,key in enumerate(keys):
                values=matrix[take,j]
                family_summaries.append(dict(family=family,conditioning=filtername,metric=key,n=len(values),
                                              median=float(np.median(values)),P2_5=float(np.quantile(values,.025)),
                                              P97_5=float(np.quantile(values,.975))))
        diagnostic=dict(family=family,source_accepted=len(rows),joint_certified=int(accepted.sum()),
                        joint_infeasible=sum(r['status']=='infeasible' for r in audit),
                        unresolved=sum(r['status']=='unresolved' for r in audit),
                        first_failure_counts=dict(Counter(r['reason'] for r in audit if r['status']!='certified')),
                        refined=sum(r['step']!=config['initial_audit_step'] for r in audit))
        for rho in config['direct_death_fractions']:
            diagnostic[f'joint_and_rho_{rho:g}']=sum(r['status']=='certified' and r[f'rho_{rho:g}_compatible'] for r in audit)
        diagnostics.append(diagnostic)
        print(json.dumps(diagnostic),flush=True)
    write(out/'parameter_audit_all.csv',combined);write(out/'parameter_estimands_all.csv',areas_rows)
    write(out/'parameter_family_summaries.csv',family_summaries)
    report=dict(archived_draws_checked=len(combined),families=diagnostics,
                source_distribution='Previously accepted, structurally conditioned partial-uncertainty draws; not a calibrated posterior',
                additional_joint_conditioning='Continuous response convolution, residual PFS-event flow and eligible control mass',
                unresolved_are_not_classified_as_infeasible=True,
                all_statuses_accounted_for=all(r['source_accepted']==r['joint_certified']+r['joint_infeasible']+r['unresolved'] for r in diagnostics))
    (reports/'parameter_audit.json').write_text(json.dumps(report,indent=2))
    print('Parameter audit complete',flush=True)


if __name__=='__main__':main()
```
