## Supplementary material for "Synthetic Longitudinal Cohorts From Aggregate PACIFIC Data: Nonidentifiability and Conditional Uncertainty": COMPLETE_CODE: run_structures.py

```
"""Compare structural scenarios separately from parameter draws and patient noise."""
import json
import os
import sys
import numpy as np
from scipy.integrate import solve_ivp
from scipy.stats import norm,binom
import survival_engine as survival
from scenario_model import ScenarioModel,baseline_states
from feasibility import certify
import joint_scenarios as joint
from io_utils import ROOT,read,write,settings


def subgroup_reference(model,clocks):
    value=0.
    for lo,hi in zip(model.knots,model.knots[1:]):
        def rhs(t,y):
            t=np.nextafter(hi,lo) if t==hi else t
            cu=model.unmeasurable*np.exp(-model.xi*np.interp(t,clocks['grid'],clocks['H_gamma']))
            kap=float(model.kappa(t)) if model.rho else 0.
            return [model.xi*float(model.gamma(t))*cu*(1-kap)-(1-model.rho)*float(model.mu(t))*y[0]]
        sol=solve_ivp(rhs,(lo,hi),[value],rtol=2e-10,atol=2e-12,max_step=.2)
        if not sol.success:raise RuntimeError(sol.message)
        value=float(sol.y[0,-1])
    cu=float(clocks['C_U'][-1]);f,p,_=baseline_states(model.rates,60)
    return dict(OS_U_60=(cu+value)/model.unmeasurable,
                OS_M_60=float((f+p-cu-value)/model.m),
                PFS_U_60=cu/model.unmeasurable,PFS_M_60=float((f-cu)/model.m))


def monte_carlo_checks(paths,truth,alpha,comparisons):
    z=float(norm.ppf(1-alpha/(2*comparisons)));checks=[]
    for key,target in truth.items():
        y=joint.individual(paths,key);actual=float(y.mean());n=len(y)
        if key.startswith('DOR_S_') or key in ['OS_M_60','OS_U_60','PFS_M_60','PFS_U_60']:
            se=float(np.sqrt(target*(1-target)/n));lo=float(binom.ppf(alpha/(2*comparisons),n,target)/n)
            hi=float(binom.ppf(1-alpha/(2*comparisons),n,target)/n);method='conditional_binomial_Bonferroni'
        else:
            mask=paths['eligible']
            variance=sum(int(g.sum())*float(y[g].astype(float).var(ddof=1)) for g in [mask,~mask])
            se=float(np.sqrt(variance)/len(y));lo=target-z*se;hi=target+z*se;method='fixed_strata_normal_MC_Bonferroni'
        checks.append(dict(metric=key,target=target,simulated=actual,error=actual-target,MC_SE=se,
                           acceptance_lower=lo,acceptance_upper=hi,method=method,
                           passed=bool(lo-1e-12<=actual<=hi+1e-12)))
    return checks


def main():
    cfg,out,reports=settings();scenarios=json.loads((ROOT/'configs/scenarios.json').read_text())
    rates=survival.load_rates(ROOT/'data/rates.csv');status=[];models={}
    steps=[cfg['initial_audit_step'],*cfg['refinement_audit_steps']]
    for scenario in scenarios:
        m=ScenarioModel(rates,ROOT/'data/response_landmarks.csv',cfg,scenario)
        cert=certify(m,steps,cfg['feasibility_tolerance'])
        status.append(dict(scenario_id=m.id,stress=bool(scenario.get('stress',False)),**cert))
        if cert['status']=='certified':models[m.id]=m
    write(out/'structural_feasibility.csv',status)
    children=np.random.SeedSequence([cfg['master_seed'],1]).spawn(len(scenarios))
    all_checks=[];all_metrics=[];analytic=[];refinements=[];streams=[];summary=[]
    comparisons=46*len(models)
    for scenario,seed in zip(scenarios,children):
        sid=scenario['id']
        if sid not in models:
            print(f'{sid}: not simulated; {next(r["reason"] for r in status if r["scenario_id"]==sid)}',flush=True);continue
        model=models[sid];clocks=model.clocks(cfg['inverse_grid_step']);fine=model.clocks(cfg['inverse_refinement_step'])
        for key,timeskey in [('H_U','grid'),('K_M','M_times')]:
            e=np.linspace(0,min(clocks[key][-1],fine[key][-1]),20001)
            delta=float(np.max(np.abs(joint.inverse(e,clocks[timeskey],clocks[key])-joint.inverse(e,fine[timeskey],fine[key]))))
            refinements.append(dict(scenario_id=sid,clock=key,probes=len(e),max_month_difference=delta,
                                    tolerance=cfg['inverse_refinement_tolerance'],passed=delta<cfg['inverse_refinement_tolerance']))
        if not all(r['passed'] for r in refinements if r['scenario_id']==sid):raise RuntimeError('Inverse refinement failed: '+sid)
        truth=joint.reference(model,cfg['landmarks']);truth.update(subgroup_reference(model,clocks))
        analytic.extend(dict(scenario_id=sid,metric=k,value=v) for k,v in truth.items())
        large_seed,rep_seed=seed.spawn(2)
        print(f'{sid}: high-N verification',flush=True)
        large=joint.simulate(cfg['structural_convergence_n'],np.random.default_rng(large_seed),model,clocks)
        checks=monte_carlo_checks(large,truth,cfg['familywise_mc_alpha'],comparisons)
        all_checks.extend(dict(scenario_id=sid,**r) for r in checks)
        if not all(r['passed'] for r in checks):
            write(out/'structural_large_N_checks.csv',all_checks);raise RuntimeError('Large-N check failed: '+sid)
        del large
        children_rep=rep_seed.spawn(cfg['structural_replicates'])
        rows=[]
        for rep,rs in enumerate(children_rep,1):
            paths=joint.simulate(476,np.random.default_rng(rs),model,clocks)
            met=joint.metrics(paths,truth)
            met['documented_responders']=int(paths['response'].sum())
            met['direct_deaths']=int(paths['direct'].sum());met['all_deaths']=int(np.isfinite(paths['death']).sum())
            row=dict(scenario_id=sid,replicate_id=rep,**met);rows.append(row);all_metrics.append(row)
            streams.append(dict(component='structural_cohort',scenario_id=sid,replicate_id=rep,spawn_key=list(rs.spawn_key)))
            if rep==1:write(out/f'example_476_{sid}.csv',joint.patient_rows(paths,model,rep))
        for key,target in truth.items():
            values=np.array([r[key] for r in rows]);se=float(values.std(ddof=1)/np.sqrt(len(values)))
            z=float(norm.ppf(1-cfg['familywise_mc_alpha']/(2*comparisons)))
            summary.append(dict(scenario_id=sid,metric=key,analytical=target,cohort_mean=float(values.mean()),
                                cohort_SD=float(values.std(ddof=1)),mean_MC_SE=se,
                                P2_5=float(np.quantile(values,.025)),P97_5=float(np.quantile(values,.975)),
                                mean_passed=bool(abs(values.mean()-target)<=z*se+1e-12)))
        print(f'{sid}: {len(rows)} cohorts complete; RM_R target {truth["RM_R"]:.6f}',flush=True)
    write(out/'structural_analytical.csv',analytic);write(out/'structural_large_N_checks.csv',all_checks)
    write(out/'structural_cohort_metrics.csv',all_metrics);write(out/'structural_cohort_summary.csv',summary)
    write(out/'structural_inverse_refinement.csv',refinements);(out/'structural_seed_streams.json').write_text(json.dumps(streams,indent=2))
    baseline=models['baseline'];historical=ScenarioModel(rates,ROOT/'data/response_landmarks.csv',cfg,
                                                       {'id':'historical_hybrid','timing':'primary'},(.284,.298))
    denom=[dict(estimand='documented_response_per_476',denominator=476,RM_response=baseline.restricted_R(),
                interpretation='Primary full-cohort documented response'),
           dict(estimand='documented_response_per_443',denominator=443,RM_response=baseline.restricted_R()/baseline.m,
                interpretation='Conditional measurable subgroup estimand; not full-cohort time'),
           dict(estimand='historical_mixed_denominator',denominator='mixed',RM_response=historical.restricted_R(),
                interpretation='Legacy sensitivity only; not generated as count-compatible cohort of 476')]
    write(out/'denominator_estimands.csv',denom)
    report=dict(scenarios_checked=len(status),certified=len(models),infeasible=sum(r['status']=='infeasible' for r in status),
                unresolved=sum(r['status']=='unresolved' for r in status),large_N_checks=len(all_checks),
                all_large_N_passed=all(r['passed'] for r in all_checks),all_cohort_means_passed=all(r['mean_passed'] for r in summary),
                cohorts=len(all_metrics),all_first_replicas_exported=True,
                rho_cap=baseline.direct_reference['rho_cap'],critical_side=baseline.direct_reference['critical_calendar_side'],
                structural_probabilities_assigned=False,software=dict(python=sys.version,numpy=np.__version__))
    (reports/'structural_verification.json').write_text(json.dumps(report,indent=2))
    if not report['all_cohort_means_passed']:raise RuntimeError('Structural cohort mean check failed')
    print(json.dumps(report,indent=2),flush=True)


if __name__=='__main__':main()
```
