## Supplementary material for "Synthetic Longitudinal Cohorts From Aggregate PACIFIC Data: Nonidentifiability and Conditional Uncertainty": COMPLETE_CODE: scenario_model.py

```
"""Structural alternatives with explicitly unestimated sensitivity parameters."""
from __future__ import annotations
import math
import numpy as np
from scipy.integrate import solve_ivp, quad
from response_model import ResponseModel


def baseline_states(rates,t):
    t=np.asarray(t,dtype=float);f=np.ones_like(t);p=np.zeros_like(t)
    for r in rates:
        dt=np.maximum(0,np.minimum(t,r['end'])-r['start'])
        lam,mu=r['lambda'],r['mu'];ef=np.exp(-lam*dt);em=np.exp(-mu*dt)
        if abs(mu-lam)<1e-10:new_p=(p+f*lam*dt)*em
        else:new_p=p*em+f*lam*ef*(-np.expm1(-(mu-lam)*dt))/(mu-lam)
        f=f*ef;p=new_p
    return f,p,1-f-p


def direct_cap(rates,horizon=60):
    ratios=[];locations=[]
    for r in rates:
        for side,t in [('right',r['start']),('left',min(r['end'],horizon))]:
            if t>horizon:continue
            pf,p,_=baseline_states(rates,t)
            ratio=float(r['mu']*p/(r['lambda']*pf)) if r['lambda']>0 else (math.inf if p>0 else 0.)
            ratios.append(ratio);locations.append(f'{t:g}_{side}')
    i=int(np.argmax(ratios));maximum=ratios[i]
    return dict(rho_cap=min(1.,1/maximum) if maximum>0 else 1.,
                max_death_to_PFS_flow_ratio=maximum,critical_calendar_side=locations[i])


class ScenarioModel(ResponseModel):
    def __init__(self,rates,response_csv,config,scenario,anchors=None):
        cfg=dict(config)
        if anchors:
            cfg['initial_response_count_anchor']=anchors[0]*cfg['cohort_n']
            cfg['mature_response_count_anchor']=anchors[1]*cfg['cohort_n']
        super().__init__(rates,response_csv,cfg)
        self.scenario=dict(scenario);self.id=scenario['id']
        self.xi=float(scenario.get('unmeasurable_gamma_multiplier',1))
        self.rho=float(scenario.get('direct_death_fraction',0))
        self.eta=float(scenario.get('DOR_onset_eta',0))
        if self.xi<0 or not 0<=self.rho<=1:raise ValueError('invalid_sensitivity_parameter')
        ce=self.eta*(self.b-self.a)/self.b;cl=-self.eta*self.a/self.b
        if max(abs(ce),abs(cl))>1:raise ValueError('nonmonotone_conditional_DOR')
        self.early_c=ce;self.late_c=cl;self.segments=[];self.atoms=[]
        timing=scenario.get('timing','primary')
        if timing in ['primary','onset5']:
            lo=2 if timing=='primary' else 5
            self.segments=[(float(lo),12.,self.a/(12-lo),ce),(12.,24.,(self.b-self.a)/12,cl)]
        elif timing in ['at2','at12','at48']:
            self.atoms=[(float({'at2':2,'at12':12,'at48':48}[timing]),self.b,0.)]
            if self.eta:raise ValueError('DOR_onset_sensitivity_requires_two_onset_groups')
        elif timing=='scheduled':
            self.atoms=[(float(t),self.a/6,0.) for t in [2,4,6,8,10,12]]
            self.atoms += [(float(t),(self.b-self.a)/4,0.) for t in [15,18,21,24]]
        else:raise ValueError('unknown_timing_scenario')
        onset_knots=[x for lo,hi,_,_ in self.segments for x in [lo,hi]]+[t for t,_,_ in self.atoms]
        self.knots=sorted({0.,self.H,*[float(r['start']) for r in rates if r['start']<self.H],
                           *[float(u+d) for u in onset_knots for d in self.dor_times if 0<=u+d<=self.H]})
        self.direct_reference=direct_cap(rates,self.H)

    def conditional_S(self,v,c):
        s=super().S(v);return s+c*s*(1-s)

    def conditional_A(self,v,c):
        a=super().A(v);v=np.asarray(v,dtype=float);squared=np.zeros_like(v)
        for i,h in enumerate(self.dor_hazards):
            dt=np.maximum(0,np.minimum(v,self.dor_times[i+1])-self.dor_times[i])
            squared+=self.dor_values[i]**2*(-np.expm1(-2*h*dt))/(2*h)
        return a+c*(a-squared)

    def conditional_exit(self,v,c):
        v=np.asarray(v,dtype=float);s=super().S(v)
        idx=np.minimum(np.searchsorted(self.dor_times,v,side='right')-1,len(self.dor_hazards)-1)
        return self.dor_hazards[idx]*s*(1+c-2*c*s)

    def R(self,t,left=False):
        t=np.asarray(t,dtype=float);out=np.zeros_like(t)
        for lo,hi,q,c in self.segments:
            out+=q*(self.conditional_A(np.maximum(0,t-lo),c)-self.conditional_A(np.maximum(0,t-hi),c))
        for u,w,c in self.atoms:
            out+=w*self.conditional_S(np.maximum(0,t-u),c)*((t>u) if left else (t>=u))
        return out

    def E(self,t,left=False):
        t=np.asarray(t,dtype=float)
        if left:t=np.nextafter(t,-np.inf)
        out=np.zeros_like(t)
        for lo,hi,q,c in self.segments:
            out+=q*(self.conditional_S(np.maximum(0,t-hi),c)-self.conditional_S(np.maximum(0,t-lo),c))
        for u,w,c in self.atoms:
            out+=w*self.conditional_exit(np.maximum(0,t-u),c)*(t>=u)
        return out

    def F(self,t,left=False):
        t=np.asarray(t,dtype=float)
        out=sum((q*np.maximum(0,np.minimum(t,hi)-lo) for lo,hi,q,c in self.segments),np.zeros_like(t))
        for u,w,c in self.atoms:out+=w*((t>u) if left else (t>=u))
        return out

    def f(self,t):
        t=np.asarray(t,dtype=float);out=np.zeros_like(t)
        for lo,hi,q,c in self.segments:out+=q*((t>=lo)&(t<hi))
        return out

    def C(self,t,left=False):return self.PF(t)-self.R(t,left)

    def G(self,t,left=False):
        time=np.nextafter(t,-np.inf) if left else t
        return self.lam(time)*self.PF(t)-self.E(t,left)

    def gamma(self,t,left=False):return self.G(t,left)/self.C(t,left)

    def mu(self,t):
        index=np.searchsorted([r['start'] for r in self.rates],t,side='right')-1
        return np.array([r['mu'] for r in self.rates])[index]

    def kappa(self,t):
        pf,p,_=baseline_states(self.rates,t)
        return self.rho*self.mu(t)*p/(self.lam(t)*pf)

    def onset_c(self,t):return np.where(np.asarray(t)<12,self.early_c,self.late_c) if self.eta else np.zeros_like(t,dtype=float)

    def sample_duration(self,budget,c):
        budget=np.asarray(budget);c=np.asarray(c)
        if np.any(budget<0) or not np.all(np.isfinite(budget)) or np.any(np.abs(c)>1):
            raise ValueError('Invalid conditional-DOR inverse input')
        # Solve for z=1-S, using expm1/log1p to retain precision near duration 0.
        loss=-np.expm1(-budget)
        denominator=1-c+np.sqrt((1-c)**2+4*c*loss)
        with np.errstate(divide='ignore',invalid='ignore'):
            z=2*loss/denominator
            z=np.where(c==1,np.sqrt(loss),z)
            hazard=np.where(c==0,budget,-np.log1p(-z))
        cuts=-np.log(self.dor_values)
        index=np.minimum(np.searchsorted(cuts,hazard,side='right')-1,len(self.dor_hazards)-1)
        v=self.dor_times[index]+(hazard-cuts[index])/self.dor_hazards[index]
        limit=-np.log(self.conditional_S(60.,c))
        v=np.where(budget==limit,60.,v)
        return np.where(budget<=limit,v,np.inf)

    def restricted_R(self):
        return sum(quad(lambda t:float(self.R(t)),lo,hi,epsabs=2e-11)[0] for lo,hi in zip(self.knots,self.knots[1:]))

    def clocks(self,step):
        grid=np.unique(np.r_[np.arange(round(self.H/step)+1)*step,self.knots])
        hg=np.empty(len(grid));start=0.
        for lo,hi in zip(self.knots,self.knots[1:]):
            def rhs(t,y):return [float(self.gamma(np.nextafter(hi,lo) if t==hi else t))]
            sol=solve_ivp(rhs,(lo,hi),[start],rtol=2e-11,atol=2e-12,dense_output=True,max_step=.2)
            if not sol.success:raise RuntimeError(sol.message)
            take=(grid>=lo)&(grid<=hi);hg[take]=sol.sol(grid[take])[0];start=float(sol.y[0,-1])
        cu=self.unmeasurable*np.exp(-self.xi*hg);cm=self.C(grid)-cu
        if np.min(cm)<=0:raise ValueError('negative_eligible_C')
        gm=self.gamma(grid)*(1-self.xi*cu/self.C(grid))/(1-cu/self.C(grid))
        if np.min(gm)<-1e-10:raise ValueError('negative_eligible_exit_hazard')
        mt=[];mk=[];jumps=[];atoms={t:w for t,w,c in self.atoms}
        for i,t in enumerate(grid):
            if t in atoms:
                pre=float(self.C(t,True)-cu[i]);post=float(cm[i])
                if pre<=atoms[t] or post<=0:raise ValueError('atom_exceeds_eligible_mass')
                kpre=-np.log(pre/self.m);kpost=-np.log(post/self.m)
                mt.extend([t,t]);mk.extend([kpre,kpost]);jumps.append((t,kpre,kpost))
            else:mt.append(t);mk.append(-np.log(cm[i]/self.m))
        mt=np.array(mt);mk=np.array(mk)
        if np.any(np.diff(mk)<=0):raise ValueError('nonmonotone_eligible_clock')
        return dict(grid=grid,H_gamma=hg,H_U=self.xi*hg,C_U=cu,C_M=cm,M_times=mt,K_M=mk,jumps=jumps)
```
