## Supplementary material for "Synthetic Longitudinal Cohorts From Aggregate PACIFIC Data: Nonidentifiability and Conditional Uncertainty": COMPLETE_CODE: survival_engine.py

```
"""Synthetic PF/P/D accounting process; no clinical progression is inferred."""
from __future__ import annotations

import csv
import math
from pathlib import Path

import numpy as np
from scipy.linalg import expm


def load_rates(path: Path) -> list[dict]:
    with path.open(newline="") as handle:
        rows = list(csv.DictReader(handle))
    result = []
    for row in rows:
        result.append({"start": float(row["start"]),
                       "end": float(row["end"]) if row["end"] else math.inf,
                       "lambda": float(row["lambda"]), "mu": float(row["mu"])})
    validate_rates(result)
    return result


def validate_rates(rates: list[dict]) -> None:
    if not rates or rates[0]["start"] != 0 or rates[-1]["end"] != math.inf:
        raise ValueError("Intervals must cover calendar time from zero to infinity.")
    for i, row in enumerate(rates):
        if not math.isfinite(row["start"]) or row["end"] <= row["start"]:
            raise ValueError("Invalid calendar interval.")
        if i and row["start"] != rates[i - 1]["end"]:
            raise ValueError("Calendar intervals must be contiguous.")
        for key in ["lambda", "mu"]:
            if not math.isfinite(row[key]) or row[key] < 0:
                raise ValueError("Rates must be finite and nonnegative.")


def event_times(starts, unit_exponentials, rates: list[dict], key: str,
                horizon: float) -> np.ndarray:
    """Invert integrated calendar hazard; infinity means not simulated by H.

    The unused Exp(1) hazard budget is carried across every calendar knot.
    Starts at infinity denote a state never entered during the horizon.
    """
    if key not in ["lambda", "mu"] or not math.isfinite(horizon) or horizon <= 0:
        raise ValueError("Invalid event specification.")
    start = np.asarray(starts, dtype=float)
    budget = np.asarray(unit_exponentials, dtype=float).copy()
    if start.shape != budget.shape or start.ndim != 1:
        raise ValueError("Inputs must be matching vectors.")
    if np.any(np.isnan(start)) or np.any(start < 0) or not np.all(np.isfinite(budget)) or np.any(budget < 0):
        raise ValueError("Invalid entry time or exponential budget.")
    result = np.full(start.shape, np.inf)
    pending = np.isfinite(start) & (start < horizon)
    for row in rates:
        left = np.maximum(start, row["start"])
        right = min(horizon, row["end"])
        active = pending & (left < right)
        hazard = row[key]
        if hazard == 0:
            continue
        capacity = hazard * np.maximum(right - left, 0)
        hit = active & (budget <= capacity)
        result[hit] = left[hit] + budget[hit] / hazard
        budget[active & ~hit] -= capacity[active & ~hit]
        pending[hit] = False
    return result


def simulate(n: int, rng: np.random.Generator, rates: list[dict], horizon=60.0):
    if not isinstance(n, int) or n <= 0:
        raise ValueError("n must be a positive integer.")
    validate_rates(rates)
    pf_exit = event_times(np.zeros(n), rng.exponential(size=n), rates, "lambda", horizon)
    death = event_times(pf_exit, rng.exponential(size=n), rates, "mu", horizon)
    validate_paths(pf_exit, death, horizon)
    return pf_exit, death


def validate_paths(pf_exit, death, horizon):
    if pf_exit.shape != death.shape or np.any(np.isnan(pf_exit)) or np.any(np.isnan(death)):
        raise ValueError("Malformed synthetic paths.")
    if np.any(pf_exit < 0) or np.any(death < pf_exit):
        raise ValueError("A death precedes entry to P.")
    if np.any(np.isfinite(pf_exit) & (pf_exit > horizon)) or np.any(np.isfinite(death) & (death > horizon)):
        raise ValueError("Events beyond the horizon must remain ungenerated.")
    durations = state_times(pf_exit, death, horizon)
    if np.min(durations) < -1e-12 or not np.allclose(durations.sum(axis=1), horizon, atol=1e-10, rtol=0):
        raise ValueError("Invalid restricted state times.")


def state_times(pf_exit, death, horizon):
    pf = np.minimum(pf_exit, horizon)
    alive = np.minimum(death, horizon)
    return np.column_stack([pf, alive - pf, horizon - alive])


def occupancy(pf_exit, death, t):
    pf = pf_exit > t
    dead = death <= t
    post = (~pf) & (~dead)
    return np.column_stack([pf, post, dead])


def analytical(rates: list[dict], time: float):
    """Independent matrix propagation and exact integrals via augmentation."""
    validate_rates(rates)
    if not math.isfinite(time) or time < 0:
        raise ValueError("Invalid analytical time.")
    state = np.array([1., 0, 0])
    areas = np.zeros(3)
    for row in rates:
        dt = max(0., min(time, row["end"]) - row["start"])
        if not dt:
            continue
        lam, mu = row["lambda"], row["mu"]
        q = np.array([[-lam, lam, 0], [0, -mu, mu], [0, 0, 0.]])
        augmented = np.zeros((6, 6))
        augmented[:3, :3] = q
        augmented[:3, 3:] = np.eye(3)
        transition = expm(augmented * dt)
        areas += state @ transition[:3, 3:]
        state = state @ transition[:3, :3]
    return state, areas


def patient_rows(pf_exit, death, config, replicate_id, stream_id):
    times = state_times(pf_exit, death, config["horizon_months"])
    h = config["horizon_months"]
    for i, (p, d, duration) in enumerate(zip(pf_exit, death, times), 1):
        yield dict(patient_id=f"SYN_R{replicate_id:04d}_P{i:04d}",
                   replicate_id=replicate_id, scenario_id=config["scenario_id"],
                   run_id=config["run_id"], synthetic=True, seed_stream_id=stream_id,
                   t_pfs_event_latent=p if np.isfinite(p) else None,
                   t_P_entry_model=p if np.isfinite(p) else None,
                   t_death_latent=d if np.isfinite(d) else None,
                   t_progression_latent=None,
                   pfs_event_type="bookkeeping_failure" if np.isfinite(p) else "not_observed_by_horizon",
                   pfs_latent_status="generated_within_horizon" if np.isfinite(p) else "beyond_horizon_not_generated",
                   death_latent_status="generated_within_horizon" if np.isfinite(d) else "beyond_horizon_not_generated",
                   t_censor_pfs=h, t_censor_os=h,
                   pfs_time_observed=min(p, h), os_time_observed=min(d, h),
                   pfs_event_observed=int(p <= h), death_event_observed=int(d <= h),
                   PF_months=float(duration[0]), P_accounting_months=float(duration[1]),
                   death_occupancy_months=float(duration[2]))


def interval_rows(pf_exit, death, horizon, replicate_id=1):
    for i, (p, d) in enumerate(zip(pf_exit, death), 1):
        for a, b, state in [(0., min(p, horizon), "PF"),
                            (p, min(d, horizon), "P_accounting"), (d, horizon, "D")]:
            if a < b:
                yield dict(patient_id=f"SYN_R{replicate_id:04d}_P{i:04d}",
                           replicate_id=replicate_id, start=a, stop=b,
                           state=state, synthetic=True)
```
