## Supplementary material for "Synthetic Longitudinal Cohorts From Aggregate PACIFIC Data: Nonidentifiability and Conditional Uncertainty": COMPLETE_CODE: verify_phase4.py

```
"""Independent checks of copied draws, exported cohorts and uncertainty tables."""
import csv
import hashlib
import json
import math
from collections import Counter
import numpy as np
from scipy.linalg import expm
from io_utils import ROOT,read,write,settings


def verify():
    cfg,out,reports=settings();tol=1e-10;examples=0;calibration_error=0.;area_error=0.;integral_error=0.
    for r in json.loads((ROOT/'data/PROVENANCE.json').read_text()):
        assert hashlib.sha256((ROOT/r['local_file']).read_bytes()).hexdigest()==r['sha256']
    audit={(r['family'],int(r['draw'])):r for r in read(out/'parameter_audit_all.csv')}
    estimands={(r['family'],int(r['draw'])):r for r in read(out/'parameter_estimands_all.csv')}
    family_checks=[]
    for family in cfg['families']:
        rows=read(ROOT/f'data/parameter_draws/draws_{family}.csv');n=len(rows);state=np.tile([1.,0,0],(n,1));at={0:state.copy()}
        integrated=np.zeros((n,3))
        for j in [1,2,3]:
            lam=np.array([float(r[f'lambda_{j}']) for r in rows]);mu=np.array([float(r[f'mu_{j}']) for r in rows])
            q=np.zeros((n,3,3));q[:,0,0]=-lam;q[:,0,1]=lam;q[:,1,1]=-mu;q[:,1,2]=mu
            augmented=np.zeros((n,6,6));augmented[:,:3,:3]=q;augmented[:,:3,3:]=np.eye(3)
            length=12 if j<3 else 36
            integrated+=np.einsum('ni,nij->nj',state,expm(augmented*length)[:,:3,3:])
            state=np.einsum('ni,nij->nj',state,expm(q*12));at[12*j]=state.copy()
            pfs=np.array([float(r[f'PFS_{12*j}']) for r in rows]);os=np.array([float(r[f'OS_{12*j}']) for r in rows])
            err=max(float(np.max(np.abs(state[:,0]-pfs))),float(np.max(np.abs(state[:,:2].sum(axis=1)-os))))
            calibration_error=max(calibration_error,err);assert err<tol
        state60=np.einsum('ni,nij->nj',at[24],expm(q*36));at[60]=state60
        ratios=[]
        for j,a,b in [(1,0,12),(2,12,24),(3,24,60)]:
            lam=np.array([float(r[f'lambda_{j}']) for r in rows]);mu=np.array([float(r[f'mu_{j}']) for r in rows])
            for t in [a,b]:ratios.append(mu*at[t][:,1]/(lam*at[t][:,0]))
        cap=np.minimum(1,1/np.max(ratios,axis=0))
        for i,row in enumerate(rows):
            ar=audit[family,int(row['draw'])]
            e=estimands[family,int(row['draw'])]
            observed=np.array([float(e['RM_R'])+float(e['RM_C']),float(e['RM_P']),float(e['RM_D'])])
            integral_error=max(integral_error,float(np.max(np.abs(observed-integrated[i]))))
            assert np.max(np.abs(observed-integrated[i]))<1e-8
            assert min(float(e[k]) for k in ['RM_R','RM_C','RM_P','RM_D'])>=-tol
            assert 0<=float(e['PFS_60'])<=float(e['OS_60'])<=1
            assert abs(float(ar['rho_cap'])-cap[i])<tol
            a=float(row['orr_initial_ITT']);b=float(row['orr_mature_ITT'])
            assert 0<=a<=b<=443/476
            assert abs(a-float(row['orr_initial_measurable'])*443/476)<tol
            if ar['status']=='certified':
                assert min(float(ar[k]) for k in ['C_lower','G_lower','C_M_lower'])>tol
            elif ar['status']=='infeasible':assert ar['reason']=='negative_residual_PFS_exit_flow' and float(ar['min_point_G']) < -tol
            else:assert ar['status']=='unresolved'
            for rho in cfg['direct_death_fractions']:
                assert (ar[f'rho_{rho:g}_compatible']=='True') == (rho<=cap[i]+tol)
        family_checks.append(dict(family=family,draws=n,certified=sum(audit[family,int(r['draw'])]['status']=='certified' for r in rows)))
    for row in read(out/'parameter_estimands_all.csv'):
        err=abs(sum(float(row[k]) for k in ['RM_R','RM_C','RM_P','RM_D'])-60);area_error=max(area_error,err);assert err<1e-8
    for path in sorted(out.glob('example_476_*.csv')):
        rows=read(path);assert len(rows)==476 and len({r['patient_id'] for r in rows})==476
        assert sum(r['measurable_disease']=='True' for r in rows)==443
        for r in rows:
            assert r['synthetic']=='True' and r['clinical_cause_identified']=='False' and r['t_progression_observed']==''
            f=float(r['pfs_time_within_horizon']) if r['pfs_time_within_horizon'] else math.inf
            d=float(r['death_time_within_horizon']) if r['death_time_within_horizon'] else math.inf
            assert 0<=f<=d and (not math.isfinite(f) or f<=60) and (not math.isfinite(d) or d<=60)
            if r['direct_death_assumed']=='True':assert f==d and math.isfinite(f) and r['pfs_cause_assumed']=='direct_death'
            assert int(r['pfs_event_observed'])==int(math.isfinite(f))
            assert int(r['death_event_observed'])==int(math.isfinite(d))
            response=r['response_documented']=='True'
            if response:
                assert r['measurable_disease']=='True'
                u=float(r['t_response_start']);v=float(r['dor_duration_latent_up_to_60']) if r['dor_duration_latent_up_to_60'] else math.inf
                assert 0<=u<f
                if math.isfinite(f):assert abs(u+v-f)<tol
                assert abs(float(r['dor_time_observed'])-min(v,60-u))<tol
                assert int(r['dor_event_observed'])==int(math.isfinite(f))
            else:assert not r['t_response_start'] and not r['dor_time_observed']
            areas=[float(r[k]) for k in ['R_months','C_months','P_months','D_months']]
            assert min(areas)>=-tol and abs(sum(areas)-60)<tol
            assert abs(float(r['os_time_observed'])-min(d,60))<tol
        examples+=len(rows)
    counts={}
    for file in ['structural_cohort_metrics.csv','nested_cohort_metrics.csv']:
        rows=read(out/file);counts[file]=len(rows)
        for r in rows:
            assert abs(sum(float(r[k]) for k in ['RM_R','RM_C','RM_P','RM_D'])-60)<1e-8
            assert 0<=float(r['R_60'])<=float(r['PFS_60'])<=float(r['OS_60'])<=1
    plan=read(out/'nested_candidate_plan.csv');assert len(plan)==cfg['parameter_outer_candidates']
    ss=np.random.SeedSequence([cfg['master_seed'],2]).spawn(2)[0]
    expected=np.sort(np.random.default_rng(ss).choice(np.arange(1,3001),cfg['parameter_outer_candidates'],replace=False))
    np.testing.assert_array_equal(expected,[int(r['draw']) for r in plan])
    bydraw=Counter(r['draw'] for r in read(out/'nested_cohort_metrics.csv'))
    assert len(bydraw)==200 and set(bydraw.values())=={20}
    for r in read(out/'variance_decomposition.csv'):
        assert abs(float(r['patient_variance'])+float(r['parameter_variance'])-float(r['total_predictive_variance']))<tol
        assert r['interval_type']=='conditional_predictive_range_not_confidence_interval'
    for f in ['parameter_audit.json','structural_verification.json','nested_verification.json']:
        content=json.loads((reports/f).read_text())
        for key in ['all_statuses_accounted_for','all_large_N_passed','all_cohort_means_passed','all_mean_checks_passed','all_ANOVA_identities_passed']:
            if key in content:assert content[key]
    result=dict(status='pass',parameter_draws_matrix_verified=15000,max_calibration_error=calibration_error,
                max_restricted_area_sum_error=area_error,max_independent_matrix_integral_error=integral_error,examples_read_and_verified=examples,
                cohort_summary_counts=counts,parameter_selection_reproduced=True,variance_identity_verified=True,
                family_checks=family_checks,clinical_causes_are_scenario_assignments_not_observations=True)
    (reports/'independent_verification.json').write_text(json.dumps(result,indent=2));return result


if __name__=='__main__':print(json.dumps(verify(),indent=2))
```
