## Supplementary material for "Synthetic Longitudinal Cohorts From Aggregate PACIFIC Data: Nonidentifiability and Conditional Uncertainty": COMPLETE_CODE: README.md

# Post-review scientific revision — 15 December 2026

This module adds sensitivity and precision analyses for the second manuscript. It uses public aggregate inputs and synthetic outputs only. It does not modify the basal preprint or the frozen phase 2–4 releases.

## Reproduction

Use Python 3.12 with the scientific dependencies in requirements-lock.txt. From this directory:

```sh
python run_revision.py fivepoint
python run_revision.py correlation
python run_revision.py nested
python run_landmark.py
python -m unittest discover -s tests -v
```

Run components in separate processes: the two frozen engine directories contain modules with identical names. Only the imported engine functions are used; inherited run scripts in engine/ are historical copies, not entry points for this module. Inputs are supplied locally, so the module does not require the original workspace paths. Original absolute paths in provenance identify origins only.

The design is in design.json. Correlation rules, seeds, sample sizes and month-12 landmark were fixed before generating these new results. These are post-review additions, not a prospectively registered trial analysis plan. The original reference, extrapolation rule and archived uncertainty outputs remain unchanged.

## Analyses and interpretation

- Five-point reconstruction fits OS/PFS at 12, 24, 36, 48 and 60 months. These are fitting targets in this sensitivity and cannot independently validate it. Response inputs remain fixed. The direct-death cap changes from 0.524658 to 0.235086, excluding rho=.25/.50 in the new family.
- Correlation sensitivity samples logit-normal calibration margins under five assumed separable Gaussian correlation matrices, retaining the first 3,000 continuously certified draws in each. Only 12/24/36-month calibration data enter these laws. Full attempt logs and pre/post-acceptance correlations are supplied; true trial covariance is unknown. Numerical histories are not simulated for this component.
- Analytic response moments respect exactly 443 measurable labels and 33 structural zero-response records. The full primary-family analytic patient variance is 0.764226 months squared; its patient share is 58.18%, versus the archived simulated 58.57%. This is a separate precision check, not an unexplained replacement.
- Predictive-quantile Monte Carlo error uses 3,000 bootstrap replicates resampling whole outer clusters, retaining their 20 inner cohorts. The 200/3000 outer finite-population correction is not applied. The response-time endpoint MC standard errors are approximately 0.078/0.085 months. Bootstrap spread quantifies numerical precision, not clinical uncertainty.
- The month-12 landmark requires alive/PF status at 12 and classifies response using onset known by 12. It regenerates the 1,000 paired phase-3 cohorts from frozen streams and verifies agreement with original metrics. Death reassignment remains retrospective; these are noncausal synthetic associations and not clinical predictions.

The tests compare rate propagation with independent matrix exponentials, moments with independent quadrature, fixed-stratum analytic variance with archived simulation, calibration residuals, support/mass balances, acceptance accounting, predictive-quantile preservation, and paired landmark group invariance. Passing tests establishes numerical consistency under assumptions, not clinical fidelity.
