## Supplementary material for "Synthetic Longitudinal Cohorts From Aggregate PACIFIC Data: Nonidentifiability and Conditional Uncertainty": COMPLETE_CODE: run_landmark.py

```
"""Prespecified post-review month-12 landmark, using frozen phase-3 streams."""
from pathlib import Path
import sys,json,csv
import numpy as np
ROOT=Path(__file__).resolve().parent;sys.path.insert(0,str(ROOT/'engine3'))
import joint_engine as joint
import survival_engine as survival
from response_model import ResponseModel
IN=ROOT/'inputs';OUT=ROOT/'outputs';cfg=json.loads((IN/'fixed_joint.json').read_text());L=json.loads((ROOT/'design.json').read_text())['landmark_month']
model=ResponseModel(survival.load_rates(IN/'rates.csv'),IN/'response_landmarks.csv',cfg);clocks=model.clocks(cfg['inverse_grid_step'])
parent=np.random.SeedSequence(cfg['master_seed']);_,repseed=parent.spawn(2);children=repseed.spawn(cfg['replicates'])
rows=[];original={(int(r['replicate_id']),r['mechanism']):r for r in csv.DictReader((IN/'paired_cohort_metrics.csv').open())};maxerr=0.
for rep,seed in enumerate(children,1):
 sa,sb,sc=seed.spawn(3);a=joint.simulate_age_clock(476,np.random.default_rng(sa),model,clocks)
 paths={'age_clock':a}
 for name,s,priority in [('transport_response_first',sb,True),('transport_nonresponse_first',sc,False)]:
  paths[name]=dict(a,death=joint.restricted_death_transport(a['pfs'],a['death'],a['response'],np.random.default_rng(s),priority))
 at_risk=(a['pfs']>L)&(a['death']>L);known=(a['onset']<=L)
 for name,b in paths.items():
  joint.validate(b,cfg);old=joint.metrics(b,cfg)
  for key in ['OS_60','PFS_60','RM_R','response_alive_fraction_60']:
   maxerr=max(maxerr,abs(old[key]-float(original[rep,name][key])))
  assert np.array_equal(at_risk,(b['pfs']>L)&(b['death']>L))
  for status in [True,False]:
   mask=at_risk&(known==status);n=int(mask.sum());alive=int((b['death'][mask]>60).sum())
   rows.append(dict(replicate_id=rep,mechanism=name,landmark_month=L,response_known_by_landmark=status,n_at_risk=n,alive_at_60=alive,fraction_alive_at_60=alive/n if n else None))
assert maxerr<1e-12
with (OUT/'landmark_cohort_metrics.csv').open('w',newline='') as h:
 w=csv.DictWriter(h,fieldnames=rows[0]);w.writeheader();w.writerows(rows)
summary=[]
for name in paths:
 for status in [True,False]:
  sub=[r for r in rows if r['mechanism']==name and r['response_known_by_landmark']==status];x=np.array([r['fraction_alive_at_60'] for r in sub if r['n_at_risk']]);n=np.array([r['n_at_risk'] for r in sub]);summary.append(dict(mechanism=name,response_known_by_landmark=status,mean_n_at_risk=float(n.mean()),cohorts_with_empty_group=int((n==0).sum()),mean_fraction=float(x.mean()),mean_MC_SE=float(x.std(ddof=1)/np.sqrt(len(x))),P2_5=float(np.quantile(x,.025)),P97_5=float(np.quantile(x,.975))))
with (OUT/'landmark_summary.csv').open('w',newline='') as h:
 w=csv.DictWriter(h,fieldnames=summary[0]);w.writeheader();w.writerows(summary)
(OUT/'landmark_verification.json').write_text(json.dumps(dict(status='pass',landmark_month=L,replicates=1000,paired_mechanisms=3,original_metric_maximum_difference=maxerr,landmark_population_identical_across_paired_mechanisms=True,response_classification_uses_only_onset_by_landmark=True,caution='The death transports remain retrospective constructions using complete histories. Landmark classification changes the estimand and removes future response-group definition, but does not confer causality or clinical prediction validity.'),indent=2))
print(json.dumps(summary,indent=2))
```
