## Supplementary material for "Synthetic Longitudinal Cohorts From Aggregate PACIFIC Data: Nonidentifiability and Conditional Uncertainty": COMPLETE_CODE: run_revision.py

```
"""Post-review sensitivities; self-contained inputs and frozen engine copies.
Run components in separate processes to avoid engine/engine3 module name collisions.
"""
from pathlib import Path
import sys,csv,json,math,hashlib,argparse
import numpy as np
from scipy.integrate import quad
from scipy.special import expit,logit
from scipy.linalg import expm
ROOT=Path(__file__).resolve().parent; IN=ROOT/'inputs'; OUT=ROOT/'outputs'
sys.path.insert(0,str(ROOT/'engine'))
from scenario_model import ScenarioModel,baseline_states
from parameter_audit import audit_family,exact_areas
from feasibility import certify
import survival_engine as survival
CFG=json.loads((IN/'phase4.json').read_text())

def read(p):
 with p.open() as handle:return list(csv.DictReader(handle))
def write(name,rows):
 rows=list(rows);fields=list(dict.fromkeys(k for r in rows for k in r))
 with (OUT/name).open('w',newline='') as h:
  w=csv.DictWriter(h,fieldnames=fields);w.writeheader();w.writerows(rows)
def save(name,obj):(OUT/name).write_text(json.dumps(obj,indent=2))
def model(rates=None):return ScenarioModel(rates or survival.load_rates(IN/'rates.csv'),IN/'response_landmarks.csv',CFG,{'id':'review_reference','timing':'primary'})

def propagate(f,p,lam,mu,dt):
 ef=np.exp(-lam*dt);em=np.exp(-mu*dt);delta=mu-lam
 with np.errstate(divide='ignore',invalid='ignore'):
  term=-np.expm1(-delta*dt)/delta
 term=np.where(abs(delta)<1e-10,dt,term)
 return f*ef,p*em+f*lam*ef*term

def fit_batch(values):
 """Columns OS12/24/36,PFS12/24/36; vector bisection, no landmark repair."""
 n=len(values);f=np.ones(n);p=np.zeros(n);lams=[];mus=[]
 for j in range(3):
  target=values[:,j];lam=-np.log(values[:,j+3]/f)/12
  lo=np.zeros(n);hi=np.full(n,.25)
  for _ in range(30):
   ff,pp=propagate(f,p,lam,hi,12);bad=ff+pp>target
   if not bad.any():break
   hi[bad]*=2
  else:raise RuntimeError('No finite rate bracket')
  for _ in range(64):
   mid=(lo+hi)/2;ff,pp=propagate(f,p,lam,mid,12);above=ff+pp>target
   lo=np.where(above,mid,lo);hi=np.where(above,hi,mid)
  mu=(lo+hi)/2;f,p=propagate(f,p,lam,mu,12)
  assert np.max(abs(f+p-target))<1e-10
  lams.append(lam);mus.append(mu)
 return np.array(lams).T,np.array(mus).T

def response_coefficients():
 m=model()
 return np.array([quad(lambda u:float(m.A(60-u)),lo,hi,epsabs=1e-10)[0]/(hi-lo) for lo,hi in [(2,12),(12,24)]])

def correlation():
 spec=json.loads((ROOT/'design.json').read_text());land=read(IN/'published_survival.csv')
 land=sorted([r for r in land if r['role']=='derivation'],key=lambda r:(r['endpoint']!='OS',int(r['time_months'])))
 assert [int(r['time_months']) for r in land]==[12,24,36]*2
 center=logit([float(r['value']) for r in land]);se=(logit([float(r['upper95']) for r in land])-logit([float(r['lower95']) for r in land]))/3.92
 summaries=[];corrrows=[];coef=response_coefficients();template=model()
 for sid,(rt,re) in enumerate(spec['correlation_scenarios']):
  name=f'temporal_{rt:g}_endpoint_{re:g}';corr=np.kron([[1,re],[re,1]],(1-rt)*np.eye(3)+rt*np.ones((3,3)))
  chol=np.linalg.cholesky(corr);rng=np.random.default_rng(np.random.SeedSequence([spec['seed'],sid]))
  accepted=[];attempts=[];rawz=[];next_attempt=0
  while len(accepted)<spec['accepted_per_scenario']:
   count=1024;z=rng.standard_normal((count,6))@chol.T;values=expit(center+z*se)
   cats=rng.dirichlet([126.5,6.5,311.5],size=count);anchors=np.c_[cats[:,0],cats[:,:2].sum(axis=1)]*443/476
   monotone=(np.diff(values[:,:3],axis=1)<0).all(axis=1)&(np.diff(values[:,3:],axis=1)<0).all(axis=1)
   ordered=(values[:,3:]<=values[:,:3]).all(axis=1);valid=monotone&ordered
   ix=np.flatnonzero(valid);lams,mus=fit_batch(values[valid]);candidates=[]
   for k,i in enumerate(ix):
    row=dict(family=name,draw=k+1,attempt=next_attempt+i+1,orr_initial_ITT=anchors[i,0],orr_mature_ITT=anchors[i,1])
    for j in range(3):row.update({f'lambda_{j+1}':lams[k,j],f'mu_{j+1}':mus[k,j]})
    candidates.append(row)
   audited=audit_family(candidates,template,IN/'response_landmarks.csv',CFG) if candidates else []
   by={int(r['source_attempt']):r for r in audited};byrow={r['attempt']:r for r in candidates}
   for i in range(count):
    aid=next_attempt+i+1;ar=by.get(aid)
    status=('nonmonotone_landmarks' if not monotone[i] else 'PFS_above_OS') if not valid[i] else ar['status']
    rec=dict(attempt=aid,status=status,**{f'{r["endpoint"]}_{r["time_months"]}':float(values[i,k]) for k,r in enumerate(land)},orr_initial_ITT=anchors[i,0],orr_mature_ITT=anchors[i,1])
    rawz.append(z[i]);attempts.append(rec)
    if status=='certified':
     row=byrow[aid];row['draw']=len(accepted)+1;row.update({k:v for k,v in ar.items() if k not in ['draw','family','source_attempt']});accepted.append(row)
    if len(accepted)==spec['accepted_per_scenario']:break
   next_attempt+=count
   if next_attempt>100000:raise RuntimeError('Insufficient feasible draws')
  areas,(pf,p)=exact_areas(accepted);a=np.array([r['orr_initial_ITT'] for r in accepted]);b=np.array([r['orr_mature_ITT'] for r in accepted]);rm=a*coef[0]+(b-a)*coef[1]
  for k,r in enumerate(accepted):r.update(RM_R=rm[k],RM_C=areas[k,0]-rm[k],RM_P=areas[k,1],RM_D=areas[k,2],OS_60=pf[k]+p[k],PFS_60=pf[k])
  write(f'correlation_draws_{sid}.csv',accepted);write(f'correlation_attempts_{sid}.csv',attempts)
  for key in ['RM_R','RM_C','RM_P','RM_D','OS_60','PFS_60','lambda_3']:
   x=np.array([r[key] for r in accepted]);summaries.append(dict(scenario=name,temporal_correlation=rt,endpoint_correlation=re,metric=key,attempts=len(attempts),accepted=len(x),acceptance_fraction=len(x)/len(attempts),mean=x.mean(),SD=x.std(ddof=1),P2_5=np.quantile(x,.025),median=np.median(x),P97_5=np.quantile(x,.975)))
  zr=np.array(rawz);za=(logit([[r[f'{q["endpoint"]}_{q["time_months"]}'] for q in land] for r in attempts if r['status']=='certified'])-center)/se
  before=np.corrcoef(zr.T);after=np.corrcoef(za.T)
  for i in range(6):
   for j in range(i+1,6):corrrows.append(dict(scenario=name,i=i,j=j,assumed=corr[i,j],proposed_empirical=before[i,j],accepted_empirical=after[i,j]))
  print(name,len(accepted),len(attempts),'attempts',flush=True)
 write('correlation_summary.csv',summaries);write('correlation_diagnostics.csv',corrrows)
 save('correlation_scope.json',dict(design='Assumed separable Gaussian correlation on six calibration logit landmarks; independent nested Dirichlet response input; continuous joint feasibility conditioning',target='3000 certified draws per declared scenario',covariance_estimated_from_trial=False,late_landmarks_used=False,primary_archived_family_unchanged=True,columns=['OS12','OS24','OS36','PFS12','PFS24','PFS36']))

def moments(v):
 S=np.array([1,.811,.700,.587,.53,.511]);haz=-np.diff(np.log(S))/12;one=two=0.
 for j,h in enumerate(haz):
  lo=12*j;span=min(max(v-lo,0),12);loss=-np.expm1(-h*span)
  one+=S[j]*loss/h;two+=2*S[j]*(lo*loss/h+(loss-h*span*np.exp(-h*span))/h**2)
 return one,two

def nested():
 par=read(IN/'draws_nested_jeffreys.csv');lookup={int(r['draw']):r for r in par};truth=read(IN/'nested_analytic_truth.csv');sim=read(IN/'nested_cohort_metrics.csv');decomp=read(IN/'variance_decomposition.csv')
 coeff=np.array([[quad(lambda u:moments(60-u)[k],lo,hi,points=[x for x in [12,24,36,48] if lo<x<hi],epsabs=1e-9)[0]/(hi-lo) for k in [0,1]] for lo,hi in [(2,12),(12,24)]])
 stats=[]
 for r in par:
  a=float(r['orr_initial_ITT']);b=float(r['orr_mature_ITT']);mean,second=a*coeff[0]+(b-a)*coeff[1];var=(second-mean**2/(443/476))/476
  stats.append(dict(draw=r['draw'],mean=mean,second_moment=second,patient_variance=var))
 write('analytic_response_moments.csv',stats);allmean=np.array([r['mean'] for r in stats]);allvar=np.array([r['patient_variance'] for r in stats]);selected=np.array([int(r['draw']) for r in truth]);selectedmeans=np.array([stats[i-1]['mean'] for i in selected])
 summary=dict(mean_3000=float(allmean.mean()),mean_200=float(selectedmeans.mean()),selection_mean_MC_SE=float(allmean.std(ddof=1)*np.sqrt((1-200/3000)/200)),analytic_patient_variance=float(allvar.mean()),analytic_patient_variance_selected=float(allvar[selected-1].mean()),parameter_variance=float(allmean.var()),analytic_patient_share_percent=float(100*allvar.mean()/(allvar.mean()+allmean.var())),fixed_eligibility_counts=True)
 save('analytic_variance_summary.json',summary)
 B=json.loads((ROOT/'design.json').read_text())['bootstrap_replicates'];rng=np.random.default_rng(2026121502);result=[]
 for key in [r['metric'] for r in decomp]:
  groups=np.array([[float(r[key]) for r in sim if int(r['draw'])==int(t['draw'])] for t in truth]);assert groups.shape==(200,20)
  q=[]
  for j in range(B):q.append(np.quantile(groups[rng.integers(0,200,200)].ravel(),[.025,.975]))
  q=np.array(q);point=np.quantile(groups,[.025,.975])
  for k,prob in enumerate([.025,.975]):result.append(dict(metric=key,probability=prob,estimate=point[k],cluster_bootstrap_MC_SE=q[:,k].std(ddof=1),bootstrap_replicates=B,first_half_MC_SE=q[:B//2,k].std(ddof=1),bootstrap_P2_5=np.quantile(q[:,k],.025),bootstrap_P97_5=np.quantile(q[:,k],.975)))
 write('predictive_quantile_MC_error.csv',result)
 save('bootstrap_scope.json',dict(method='Resample whole outer clusters with replacement, retain their 20 inner cohorts; no second inner resampling',outer_clusters=200,inner_per_cluster=20,bootstrap_replicates=B,finite_population_correction_applied=False,caution='Approximate Monte Carlo precision conditional on the archived design; bootstrap bands are not clinical confidence intervals. Ignoring the outer 200/3000 sampling fraction is conservative for mean-like quantities; quantile behavior is assessed approximately.'))
 print('Nested precision complete',flush=True)

def fivepoint():
 land=read(IN/'published_survival.csv');by={(r['endpoint'],int(r['time_months'])):float(r['value']) for r in land};f=p=0.;f=1.;rates=[];start=0
 from scipy.optimize import brentq
 for end in [12,24,36,48,60]:
  lam=-np.log(by['PFS',end]/f)/(end-start);target=by['OS',end]
  def fun(mu):
   ff,pp=propagate(np.array(f),np.array(p),np.array(lam),np.array(mu),end-start);return float(ff+pp-target)
  hi=.25
  while fun(hi)>0:hi*=2
  mu=brentq(fun,0,hi,xtol=1e-14);rates.append(dict(start=start,end=end,**{'lambda':lam,'mu':mu}));f,p=propagate(f,p,lam,mu,end-start);start=end
 rates[-1]['end']=math.inf;m=model(rates);cert=certify(m,[.05,.005,.0005],1e-10);write('fivepoint_rates.csv',rates)
 rows=[]
 for t in [12,24,36,48,60]:
  ff,pp,_=baseline_states(rates,t)
  for e,v in [('OS',ff+pp),('PFS',ff)]:rows.append(dict(endpoint=e,month=t,target=by[e,t],fitted=float(v),difference_pp=100*(v-by[e,t])))
 write('fivepoint_fit.csv',rows)
 # Independent block-matrix area calculation across all five intervals.
 state=np.array([1.,0.,0.]);areas=np.zeros(3)
 for r in rates:
  q=np.array([[-r['lambda'],r['lambda'],0],[0,-r['mu'],r['mu']],[0,0,0.]])
  aug=np.zeros((6,6));aug[:3,:3]=q;aug[:3,3:]=np.eye(3);block=expm(aug*12)
  areas+=state@block[:3,3:];state=state@block[:3,:3]
 rtime=m.restricted_R();save('fivepoint_summary.json',dict(analysis='Post-review five-landmark reconstruction sensitivity; all five points are fitted, no independent late check',feasibility=cert,RM_R=rtime,RM_C=float(areas[0]-rtime),RM_P=float(areas[1]),RM_D=float(areas[2]),maximum_landmark_error=max(abs(r['difference_pp']) for r in rows),late_points_used_for_fit=True,baseline_changed=False))
 print('Five-point sensitivity',cert['status'],flush=True)

if __name__=='__main__':
 parser=argparse.ArgumentParser();parser.add_argument('component',choices=['correlation','nested','fivepoint']);args=parser.parse_args();globals()[args.component]()
```
