## Supplementary material for "Synthetic Longitudinal Cohorts From Aggregate PACIFIC Data: Nonidentifiability and Conditional Uncertainty": COMPLETE_CODE: test_revision.py

```
import sys,json,csv,unittest
from pathlib import Path
import numpy as np
from scipy.integrate import quad
from scipy.linalg import expm
ROOT=Path(__file__).resolve().parents[1];sys.path.insert(0,str(ROOT));import run_revision as r

def read(name):return r.read(ROOT/'outputs'/name)
class ReviewRevisionTests(unittest.TestCase):
 def test_vector_rates_against_independent_matrix_calculation(self):
  maximum=0.
  for scenario in range(5):
   draws=read(f'correlation_draws_{scenario}.csv');attempt={x['attempt']:x for x in read(f'correlation_attempts_{scenario}.csv')}
   for row in draws[::31]:
    s=np.array([1.,0,0]);a=attempt[row['attempt']]
    for j,t in enumerate([12,24,36],1):
     lam=float(row[f'lambda_{j}']);mu=float(row[f'mu_{j}']);q=np.array([[-lam,lam,0],[0,-mu,mu],[0,0,0.]])
     s=s@expm(q*12);maximum=max(maximum,abs(s[0]-float(a[f'PFS_{t}'])),abs(s[:2].sum()-float(a[f'OS_{t}'])))
  self.assertLess(maximum,1e-10)
 def test_correlation_input_and_conditioning_accounting(self):
  for scenario in range(5):
   draws=read(f'correlation_draws_{scenario}.csv');attempt=read(f'correlation_attempts_{scenario}.csv')
   self.assertEqual(len(draws),3000);self.assertEqual(sum(x['status']=='certified' for x in attempt),3000)
   self.assertEqual(attempt[-1]['status'],'certified')
   self.assertTrue(all(x['status']=='certified' and float(x['G_lower'])>0 and float(x['C_M_lower'])>0 for x in draws))
  for x in read('correlation_diagnostics.csv'):self.assertLess(abs(float(x['proposed_empirical'])-float(x['assumed'])),.07)
 def test_restricted_times_sum_and_support(self):
  for scenario in range(5):
   for x in read(f'correlation_draws_{scenario}.csv'):
    self.assertAlmostEqual(sum(float(x[k]) for k in ['RM_R','RM_C','RM_P','RM_D']),60,places=9)
    self.assertTrue(0<=float(x['PFS_60'])<=float(x['OS_60'])<=1)
 def test_analytic_second_moment_independent_quadrature(self):
  S=np.array([1,.811,.7,.587,.53,.511]);haz=-np.diff(np.log(S))/12
  def surv(v):
   j=min(int(v//12),4);return S[j]*np.exp(-haz[j]*(v-12*j))
  for v in [0,5,12,23,36,48,58,60]:
   second=quad(lambda u:2*u*surv(u),0,v,points=[x for x in [12,24,36,48] if x<v],epsabs=1e-8)[0]
   self.assertAlmostEqual(r.moments(v)[1],second,places=7)
 def test_analytic_moments_against_archived_truth_and_variance(self):
  moments={x['draw']:x for x in read('analytic_response_moments.csv')};truth=r.read(ROOT/'inputs/nested_analytic_truth.csv')
  for x in truth:self.assertAlmostEqual(float(moments[x['draw']]['mean']),float(x['RM_R']),places=9)
  s=json.loads((ROOT/'outputs/analytic_variance_summary.json').read_text());v=next(x for x in r.read(ROOT/'inputs/variance_decomposition.csv') if x['metric']=='RM_R')
  self.assertLess(abs(s['analytic_patient_variance_selected']-float(v['patient_variance'])),3*float(v['patient_variance_estimate_MC_SE']))
 def test_bootstrap_preserves_published_quantiles(self):
  original={x['metric']:x for x in r.read(ROOT/'inputs/variance_decomposition.csv')}
  for x in read('predictive_quantile_MC_error.csv'):
   col='nested_predictive_P2_5' if float(x['probability'])<.5 else 'nested_predictive_P97_5'
   self.assertAlmostEqual(float(x['estimate']),float(original[x['metric']][col]),places=10)
   self.assertGreater(float(x['cluster_bootstrap_MC_SE']),0)
 def test_fivepoint_reconstruction_and_joint_feasibility(self):
  s=json.loads((ROOT/'outputs/fivepoint_summary.json').read_text());self.assertEqual(s['feasibility']['status'],'certified')
  self.assertLess(s['maximum_landmark_error'],1e-8);self.assertAlmostEqual(sum(s[x] for x in ['RM_R','RM_C','RM_P','RM_D']),60,places=9)
  self.assertLess(s['feasibility']['rho_cap'],.25);self.assertTrue(s['late_points_used_for_fit']);self.assertFalse(s['baseline_changed'])
 def test_landmark_original_reproduction_and_fixed_groups(self):
  s=json.loads((ROOT/'outputs/landmark_verification.json').read_text());self.assertLess(s['original_metric_maximum_difference'],1e-12)
  rows=read('landmark_cohort_metrics.csv');self.assertEqual(len(rows),6000)
  for rep in range(1,1001):
   sub=[x for x in rows if int(x['replicate_id'])==rep]
   for status in ['True','False']:
    group=[x for x in sub if x['response_known_by_landmark']==status];self.assertEqual(len({x['n_at_risk'] for x in group}),1)
    self.assertTrue(all(0<=float(x['fraction_alive_at_60'])<=1 for x in group))
if __name__=='__main__':unittest.main()
```
