## Supplementary material for "Synthetic Longitudinal Cohorts From Aggregate PACIFIC Data: Nonidentifiability and Conditional Uncertainty": COMPLETE_CODE: reference_manuscript.docx

Response and Survival State Occupancy After Durvalumab in PACIFIC: Reconstruction From Published Aggregate Data

*Original research*

**Authors:** A.J. Wals Zurita; M.A. González Ruíz; D. Muñoz Carmona; J. Pachón Ibáñez; G. Campos Rivera; C. Míguez Sánchez

**Affiliation:** Department of Radiation Oncology, Hospital Universitario Virgen Macarena, Seville, Spain

**Corresponding author:** A.J. Wals Zurita

### Highlights

- Published PACIFIC aggregates support an assumption-dependent reconstruction of response occupancy.
- The primary estimand uses all 476 randomized durvalumab patients and documented-response counts.
- Restricted mean documented-response time to 60 months is 10.16 months per randomized patient.
- Dependence assumptions and event-flow compatibility affect partial uncertainty summaries.
- Marginal occupancies do not identify individual histories, clinical progression flows, or resource needs.

### Abstract

Background: Probability of being in response (PBIR) integrates response occurrence and persistence. We reconstructed response and survival state occupancy after durvalumab in PACIFIC from published aggregates, separating evidence from structural assumptions.

Methods: The population comprised 476 randomized durvalumab patients. A piecewise continuous-time PF/P/D accounting model was calibrated to OS/PFS landmarks through month 36; months 48/60 were reserved for same-cohort extrapolation checks. Assumed documented-response onset rose from zero at month 2 to 126/476 at month 12 and 132/476 at month 24. Convolution with conditional duration of response (DOR) yielded response occupancy. Partial uncertainty used assumed nested-category Dirichlet sampling, alternative dependence scenarios, and checks of nonnegative occupancies and compatible response-ending/PFS-event flows. Restricted state times were integrated to 60 months.

Results: Restricted mean times were 10.16 months in documented response, 18.45 in PF without documented response, 10.71 alive after a PFS event, and 20.69 in death. Response represented 35.5% of modeled PF time. Conditional partial plausibility ranges were 8.73–11.65, 15.49–20.42, 8.60–13.85, and 18.69–22.62 months, respectively. Reserved-landmark RMSE was 0.60 percentage points for OS and 1.56 for PFS; 60-month PFS was 30.9% versus 33.1% reported. Post hoc delayed-onset and common-onset scenarios gave 9.95 and 9.51 response months. Changing only survival calibration left response time unchanged by construction.

Conclusions: Aggregate-data reconstruction illustrates PBIR and partitioned survival under explicit timing, denominator and dependence assumptions. Approximately 10.2 response months is a model-based population summary, not an identified individual trajectory or causal effect. Partial uncertainty remains conditional on unobserved dependence and fixed DOR/onset specifications.

Keywords: probability of being in response; PACIFIC; aggregate data; state occupancy; restricted mean response time; structural uncertainty

### 1. Introduction

PACIFIC established durvalumab consolidation after concurrent chemoradiotherapy for unresectable stage III non-small-cell lung cancer [1,2]. Its published OS/PFS and response summaries describe different aspects of follow-up but do not reveal the joint histories of response, progression and death. Combining them requires assumptions about response onset, denominators and dependence.

PBIR integrates response occurrence and persistence over time. Temkin introduced a transient-state approach to response, and Huang and colleagues related response-based summaries to mean duration incorporating nonresponders [3,4]. Its area over a finite horizon is restricted mean time in response in the population defined, including zero response time for those who never respond. Partitioned survival models similarly derive state membership from marginal curves; their structural assumptions require scrutiny [5].

Our contribution is an auditable reconstruction from published aggregates, rather than a new PBIR estimand. We combine a parsimonious survival accounting model with response-onset scenarios and conditional DOR, quantify sensitivity to unobserved dependence, and examine whether implied event flows can be nonnegative. We do not reconstruct PACIFIC patient records or estimate a treatment effect relative to placebo.

### 2. Methods

#### 2.1 Evidence, population and estimand

Time zero was PACIFIC randomization and the horizon 60 months. OS/PFS refer to 476 randomized durvalumab patients. Response was reported in 443 with measurable disease: 126 responses initially (6 CR, 120 PR) and 132 at mature follow-up [1,2]. The mature response summary includes unconfirmed responses. Table S1 lists point estimates, pointwise intervals, counts, denominators and sources.

The primary response estimand is documented-response time per randomized patient. We therefore use exact ratios 126/476 and 132/476. Patients outside the measurable-disease denominator contribute no represented documented response in this convention; absence of biological response is not established. We do not assume that survival within the measurable subgroup equals ITT survival. The earlier convention applying 0.284/0.298 directly to full-cohort survival is retained only as a historical modeling sensitivity, because it mixes denominators.

#### 2.2 Survival accounting component

All patients start progression-free (PF). The progressive PF/P/D model uses interval-specific rates, with D absorbing [6]. P is an accounting state alive after a PFS event. For a row state vector, propagation uses the matrix exponential of

*Qᵢ = [[−λᵢ, λᵢ, 0], [0, −μᵢ, μᵢ], [0, 0, 0]].*

PFS equals PF and OS equals PF+P. For each of 0–12, 12–24 and 24–36 months, λ is −log[PFS(b)/PFS(a)]/(b−a), and μ is solved by bounded bisection to the paired OS endpoint after checking finite nonnegative-rate feasibility. The 24–36-month rates remain constant afterwards. Exact reproduction of calibration landmarks is imposed by construction, not validation.

The absence of a direct PF→D transition is a closure restriction. Because PFS events include death without prior progression, λPF is a total PFS-event flow and cannot be mapped to clinical progression or salvage demand. Likewise, μ is an effective accounting rate, not identified post-progression mortality. Adding direct PF→D transitions introduces degrees of freedom not separated by these landmarks [7].

#### 2.3 Response reconstruction and restricted time

DOR is measured from first documented CR/PR until progression or death without prior progression [9]. Censoring is incomplete observation, not a clinical transition. We interpolated the five DOR survival landmarks exponentially with hazards constant over response durations 0–12, 12–24, 24–36, 36–48 and 48–60 months. Applying the same DOR survival S_DOR(v) regardless of onset u is a stationarity assumption, not an identified association.

*R(t) = ∫₀ᵗ Sᴅᴏʀ(t−u) dFᵣ(u).*

F_R is a subdistribution with final mass 132/476. The primary timing is zero before month 2, linear to 126/476 at month 12, linear to 132/476 at month 24, and constant thereafter. These calendar anchors are assumptions; the reported response counts are not observed onset quantiles. The model-based marginal components are R, C=PFS−R, P=OS−PFS and D=1−OS. C is residual PF occupancy, not pure SD or an identified return state after response. CR and PR are not dynamically separated.

For state k, restricted time is ∫₀⁶⁰ occupancy_k(t)dt. This differs from DOR conditional on responding and from survival measured after entry into P. Death time is the part of the fixed horizon after death. Convolution assigned response increments to right endpoints on a 0.05-month grid; areas used trapezoidal integration. The continuous-convolution limit was checked separately (Supplementary Methods S2).

#### 2.4 Structural flow diagnostics and uncertainty

For the additional mechanism in which every DOR-ending event is a first PFS event, let E_R(t)=∫h(t−u)S_DOR(t−u)dF_R(u). Its implied hazards are h_R=E_R/R and h_C=[λPF−E_R]/C. Nonnegative λPF−E_R is required for this mechanism. These are assumption-dependent decompositions, not observed hazards or causal comparisons. The marginal partition alone does not identify a unique joint process.

The primary partial uncertainty analysis retained 3,000 draws, seed 20260729. Six OS/PFS calibration landmarks were sampled independently on the logit scale using pointwise 95% intervals. Response proportions among the 443 measurable patients were sampled as Dirichlet(126.5,6.5,311.5), representing initial, additional, and never responders, then scaled by 443/476. Fixed nested categories across cuts are an assumption; aggregate counts do not verify patient overlap or exclude reclassification.

Draws required monotone OS/PFS, PFS≤OS, finite nonnegative rates, nonnegative occupancies, R≤PF, state sums one, and nonnegative residual PFS-event flow. Both one-sided duration/calendar hazard limits were checked. Tolerances were 10⁻¹⁰ for probabilities/flows and 10⁻⁸ months for the horizon identity. Sampling continued after rejection; curves were not clipped. Dependence sensitivities included common-quantile beta coupling, an assumed four-category overlap of 100 patients, and independent beta draws conditioned on order. A matched nested analysis enforcing occupancy but not flow compatibility isolated that additional restriction (S3).

The reported percentiles are conditional partial plausibility summaries. Rejection conditions alter the sampled joint distribution; they do not supply missing covariance. DOR and onset form remain fixed, and the unknown joint law of landmarks and response counts is not recovered. These ranges are neither frequentist confidence intervals nor calibrated Bayesian credible intervals.

#### 2.5 Checks and sensitivity analyses

The 48/60-month OS/PFS landmarks were reserved for extrapolation checks using the same cohort and curves. This is not external validation. Independent implementations compared matrix exponentials, closed propagation, response kernels and every accepted draw. Deterministic alternatives examined earliest and visit-scheduled response, the historical denominator convention, and post hoc onset from month 5, all responses at month 12, linear DOR, and fitting all five survival landmarks. The latter consumes the reserved checks and cannot validate extrapolation. PACIFIC-R is discussed contextually rather than used as a calibration or validation dataset.

### 3. Results

#### 3.1 Survival and primary occupancy

Monthly λ rates were 0.04876584, 0.01777647 and 0.01044261; corresponding μ rates were 0.07859084, 0.05788036 and 0.04204996. Calibration landmarks were reproduced exactly. At 48 months, OS was 48.94% versus 49.7% reported and PFS 35.02% versus 35.0%; at 60 months, OS was 42.52% versus 42.9% and PFS 30.90% versus 33.1%. Reserved-check RMSE was 0.60 and 1.56 percentage points, respectively (Figure 1; Table S5).

Restricted time in documented response was 10.16 months, or 35.5% of the 28.61 modeled PF months. Other restricted times were 18.45 in C, 10.71 in P and 20.69 in D (Table 1; Figure 2). The approximately 10.92 months from the historical convention is reproduced as a denominator sensitivity; it is not the primary full-cohort estimate.

Table 1. Primary restricted state times to 60 months, per randomized patient

| **Model component** | **Point, months** | **Median of draws** | **Partial range** |
| --- | --- | --- | --- |
| Documented response | 10.16 | 10.16 | 8.73–11.65 |
| PF without documented response | 18.45 | 18.04 | 15.49–20.42 |
| Alive after a PFS event | 10.71 | 11.03 | 8.60–13.85 |
| Death | 20.69 | 20.76 | 18.69–22.62 |

Point estimates and draw summaries have different roles. Columns of medians or marginal percentiles need not sum to 60. Ranges are conditional on the nested-response and flow-compatible uncertainty specification.

#### 3.2 Structural diagnostics and sensitivity

The implied h_R and h_C at months 6, 18 and 36 were approximately 0.01746/0.05374, 0.01553/0.01962 and 0.01455/0.00697 per month (Table S7). The order reverses after the month-24 survival-rate change for part of follow-up. This feature arises within the imposed duration/calendar-time combination and does not establish a harmful effect of response. It persists under simple denominator rescaling.

The primary uncertainty run required 4,582 attempts for 3,000 accepted draws. Of the rejected attempts, 1,230 failed the additional flow constraint. This selection is substantial and is reported as a structural condition. The nested occupancy-only comparator produced response median/range 10.16/8.75–11.66 months. Other dependence scenarios and state summaries are in Tables S6–S8 and Figure S2.

Earliest detection gave 10.96 response months and scheduled detection 10.15. Post hoc onset from month 5 gave 9.95, a common month-12 onset 9.51, and linear DOR 10.18. Fitting all five survival landmarks kept response time at 10.16 by construction while changing C/P/D areas (Table S4). Thus, unchanged R under that refit is a mathematical consequence of its independent calculation, not extra evidence of robustness.

### 4. Discussion

The analysis reconstructs a documented-response component of PF time using published summaries and explicit bridges where joint information is missing. Its approximately 10.2 response months are a conditional model-based estimate in the randomized cohort. Positioning the result within PBIR and partitioned-survival literature clarifies that the contribution is transparent aggregate reconstruction and sensitivity analysis, rather than a newly identified endpoint [3–5].

The distinction between documentation and biological response is essential. Scaling reported counts to 476 aligns the primary denominator with OS/PFS; it does not establish response status among the 33 patients outside the measurable-disease denominator. Separately, fixed nesting of initial and mature response classifications is not demonstrated by aggregate counts. The Dirichlet model is coherent for those assumed categories, whereas conditioning independent beta draws on their order shifts their marginal distributions. Neither approach determines the unreported overlap or duration dependence.

Flow compatibility adds another visible structural restriction. Although a nonnegative occupancy partition is necessary, it need not permit the selected mechanism in which DOR ends only at a PFS event. Conditioning on nonnegative residual flow substantially changes which landmark combinations are retained. The implied hazard inversion is a warning against treating these quantities as observed prognostic effects. Simulating joint patient trajectories would require a separately specified and checked coupling; matching these marginals would not validate individual fidelity.

The main limitations are uncertain response-onset timing; unknown dependence among survival landmarks and response summaries; DOR treated as stationary and fixed; lack of subgroup survival and individual event/censoring histories; and the survival closure excluding direct PF→D. The 48/60-month exercise checks extrapolation against reserved points from the same curves. It validates neither response reconstruction nor a clinical transition mechanism. The remaining PFS shortfall at 60 months suggests limited flexibility of the held final hazard.

PACIFIC-R provides contextual long-term outcomes: its mature report gives five-year rwPFS 35.2% and OS 49.2% [8]. Follow-up starts at first durvalumab infusion, and population, treatment pathways and progression assessment differ from PACIFIC. These numbers are not used to calculate model error or establish external validation.

No individual prediction, causal treatment comparison, health-economic effect, or resource requirement is estimated. In particular, total PFS-event flow cannot be converted into diagnostic or salvage demand, and the effective death rate cannot be interpreted as measured post-progression mortality. Such applications require additional clinical and resource data.

### 5. Conclusions

Published PACIFIC aggregates support an auditable, assumption-dependent reconstruction of response and survival occupancy. With a documented-response estimand in all 476 randomized durvalumab patients, restricted mean response time is approximately 10.16 months to month 60. Timing, dependence, denominator and flow assumptions must accompany that number. The reconstruction supplies neither a unique patient-level history nor validated clinical or operational predictions.

### Declarations

Ethics approval and consent: Not applicable; only published aggregate data were used. Funding: No external funding. Competing interests: The authors declare no competing interests.

Preprint availability: An earlier version of this manuscript was posted on medRxiv ([doi:10.1101/2025.10.01.25337053](https://doi.org/10.1101/2025.10.01.25337053)).

Data and code: A versioned reproducibility package accompanies this manuscript, with aggregate inputs, configuration, executable analysis, tests, accepted parameters, attempt-level diagnostics and numerical verification. The accompanying Supplementary Code is version 0.3.0.

AI assistance: An AI coding and editing assistant supported implementation, computational checking and editorial preparation. No individual trial records were supplied. Scientific interpretation and approval of the final submission remain the responsibility of the authors.

Author contributions: Conceptualization: A.J.W.Z. and M.A.G.R.; methodology: A.J.W.Z. and C.M.S.; software and formal analysis: A.J.W.Z.; validation: J.P.I., D.M.C., and C.M.S.; investigation: A.J.W.Z., M.A.G.R., and G.C.R.; writing: all authors; supervision: A.J.W.Z.

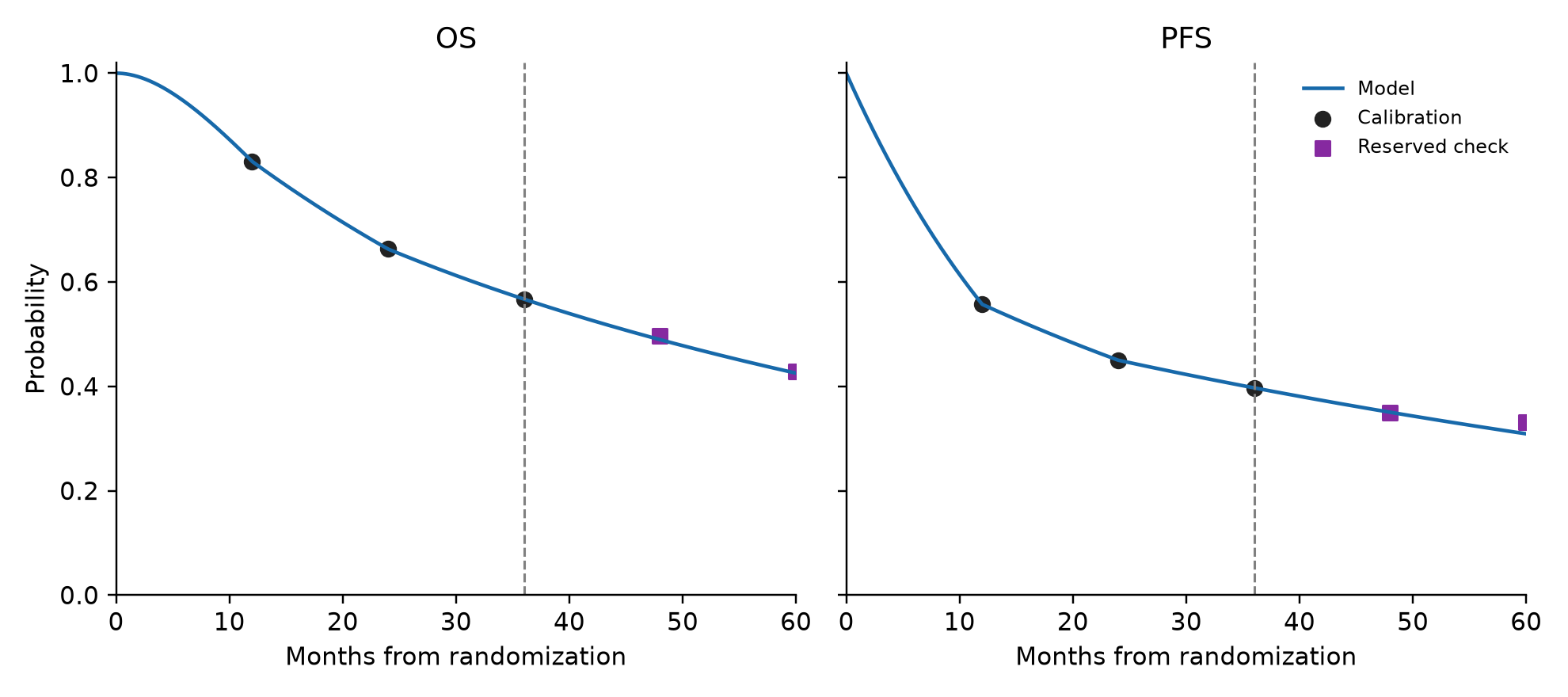

Figure 1. Survival accounting model and reserved extrapolation checks. Circles denote calibration landmarks through month 36; squares denote reported 48/60-month landmarks withheld from calibration. All originate from the same trial curves. The dashed line marks the end of calibration.

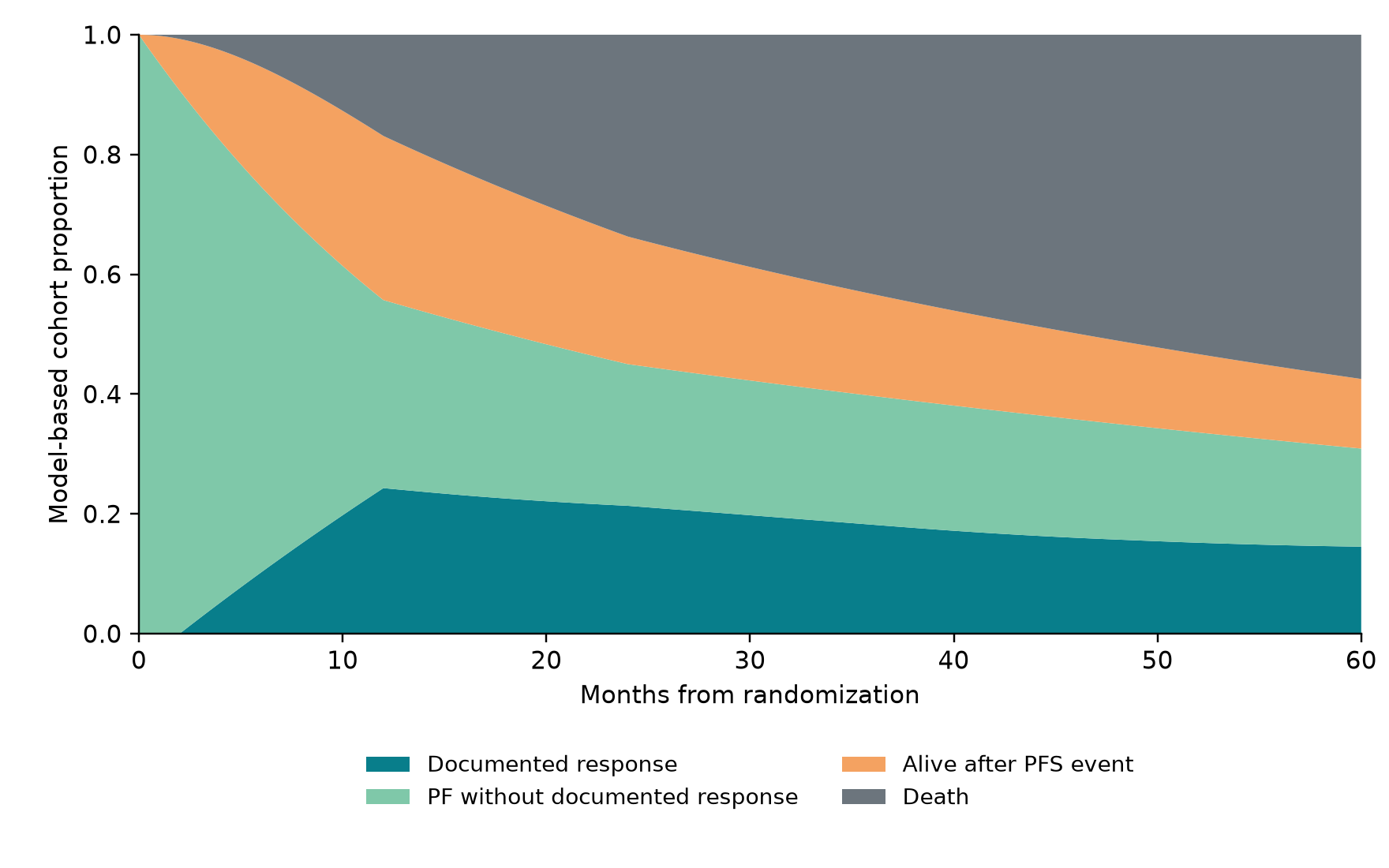

Figure 2. Primary model-based marginal occupancy in the randomized cohort, with exact response anchors 126/476 and 132/476. Response is DOR-defined documented-response occupancy; C is residual PF occupancy. P denotes alive-after-PFS-event occupancy in the accounting model.
