## Supplementary material for "Synthetic Longitudinal Cohorts From Aggregate PACIFIC Data: Nonidentifiability and Conditional Uncertainty": COMPLETE_CODE: add_abbreviations.py

```
"""Add an end-matter glossary without changing scientific tables or equations."""
from pathlib import Path
from copy import deepcopy
import shutil,json,re,hashlib,sys
from docx import Document
from docx.shared import Inches,Pt,RGBColor
from docx.oxml import OxmlElement
from docx.oxml.ns import qn
from lxml import etree
ROOT=Path(__file__).resolve().parents[1]
BACK=ROOT/'revisions/2026-12-15_abbreviations/before'
ROWS=[
 ('AI','Artificial intelligence'),('CI','Confidence interval'),('CR','Complete response'),('CSV','Comma-separated values'),('DOR','Duration of response'),('KM','Kaplan-Meier'),('LLM','Large language model'),('MC','Monte Carlo'),('ORR','Objective response rate'),('OS','Overall survival'),('PACIFIC','Name of the phase III randomized trial of durvalumab after chemoradiotherapy'),('PBIR','Probability of being in response'),('PF','Progression-free'),('PFS','Progression-free survival'),('PR','Partial response'),('RM','Restricted mean'),('SD','Standard deviation'),('pp','Percentage points')]
CAPTION='Abbreviations used in the manuscript and supplement'
NOTE='PACIFIC is a trial name, not an expanded acronym. Single-letter state symbols and Greek parameters are mathematical notation defined in Methods. KM denotes Kaplan-Meier when referring to survival curves; K_M(t) denotes a distinct model-specific cumulative exit clock in Supplementary Methods S3.'
PATHS=['documents/MANUSCRIPT_DRAFT_EN.docx','documents/MANUSCRIPT_DRAFT_EN.pdf','documents/MANUSCRIPT_DRAFT_EN.md','tools/build_manuscripts.py','tools/verify_manuscripts.py','reports/verification.json']
assert not BACK.exists(),'Snapshot exists; inspect before rerunning'
BACK.mkdir(parents=True)
for rel in PATHS:
 src=ROOT/rel;dst=BACK/rel;dst.parent.mkdir(parents=True,exist_ok=True);shutil.copy2(src,dst)
(ROOT/'revisions/2026-12-15_abbreviations/BEFORE_SHA256.json').write_text(json.dumps({rel:hashlib.sha256((BACK/rel).read_bytes()).hexdigest() for rel in PATHS},indent=2))
p=ROOT/'documents/MANUSCRIPT_DRAFT_EN.docx';d=Document(p)
assert not any(q.text=='Abbreviations' for q in d.paragraphs)
oldtables=[t._tbl.xml for t in d.tables];oldmath=[etree.tostring(x) for x in d._element.body.xpath('.//m:oMath')]
# Define first abstract occurrences and two subsequently used abbreviations.
CHANGES=[('a duration-dependent response generator','a response generator based on duration of response (DOR)'),('identical response, DOR, PFS and OS marginals','identical response, DOR, progression-free survival (PFS) and overall survival (OS) marginals'),('published Kaplan-Meier curves support','published Kaplan-Meier (KM) curves support'),('AI assistance: An AI','Artificial intelligence (AI) assistance: An AI')]
for old,new in CHANGES:
 matches=[q for q in d.paragraphs if old in q.text];assert len(matches)==1,(old,len(matches));q=matches[0]
 matches=[run for run in q.runs if old in run.text];assert len(matches)==1,old
 matches[0].text=matches[0].text.replace(old,new)
anchor=next(q for q in d.paragraphs if q.text=='Research transparency')
q=anchor.insert_paragraph_before('Abbreviations','Heading 1');q.paragraph_format.keep_with_next=True
cap=anchor.insert_paragraph_before(CAPTION,'Caption');cap.paragraph_format.keep_with_next=True
# Author the glossary using the same tested table helper as existing manuscript tables.
sys.path.insert(0,str(ROOT/'tools'))
import doc_helpers as h
h.TEXT.clear()
tab=h.table(d,'TEMPORARY CAPTION',['Abbreviation / name','Definition'],ROWS,[1.2,5.3])
# Remove only the new helper caption; put the table at the requested anchor.
helpercap=next(q for q in d.paragraphs if q.text=='TEMPORARY CAPTION');helpercap._p.getparent().remove(helpercap._p)
anchor._p.addprevious(tab._tbl)
note=anchor.insert_paragraph_before('',style='Normal');h.scientific_runs(note,NOTE)
for run in note.runs:run.font.size=Pt(9)
assert oldtables==[t._tbl.xml for t in d.tables[:4]]
assert oldmath==[etree.tostring(x) for x in d._element.body.xpath('.//m:oMath')]
d.save(p)
# Synchronize manuscript text source and builder for future regeneration.
md=ROOT/'documents/MANUSCRIPT_DRAFT_EN.md';s=md.read_text()
for old,new in CHANGES:
 assert s.count(old)==1,old;s=s.replace(old,new)
glossary='Abbreviations\n\n'+CAPTION+'\nAbbreviation / name | Definition\n'+'\n'.join(a+' | '+b for a,b in ROWS)+'\n\n'+NOTE
assert '\n\nResearch transparency\n\n' in s;s=s.replace('\n\nResearch transparency\n\n','\n\n'+glossary+'\n\nResearch transparency\n\n',1);md.write_text(s)
p=ROOT/'tools/build_manuscripts.py';s=p.read_text()
for old,new in CHANGES:
 assert s.count(old)==1,old;s=s.replace(old,new)
marker="heading(m,'Research transparency')";assert s.count(marker)==1
s=s.replace(marker,"heading(m,'Abbreviations')\ntable(m,"+repr(CAPTION)+",['Abbreviation / name','Definition'],"+repr(ROWS)+",[1.2,5.3])\np(m,"+repr(NOTE)+")\n"+marker);p.write_text(s)
p=ROOT/'tools/verify_manuscripts.py';s=p.read_text().replace('assert len(main.tables)==4 and len(sup.tables)==14','assert len(main.tables)==5 and len(sup.tables)==14').replace("('MANUSCRIPT_DRAFT_EN',main,3,4)","('MANUSCRIPT_DRAFT_EN',main,3,5)")
# Add a focused glossary check alongside existing numerical table checks.
s=s.replace("A={(r['scenario_id']", "assert main.tables[4].rows[0].cells[0].text=='Abbreviation / name'\nassert len(main.tables[4].rows)==19\nassert [(row.cells[0].text,row.cells[1].text) for row in main.tables[4].rows[1:]]=="+repr(ROWS)+"\nA={(r['scenario_id']",1);p.write_text(s)
(ROOT/'documents/ABBREVIATIONS_EN.txt').write_text(CAPTION+'\n\n'+'\n'.join(a+' - '+b for a,b in ROWS)+'\n\n'+NOTE+'\n')
(ROOT/'reports/ABBREVIATIONS_CHANGELOG_2026-12-15.md').write_text('''# Abbreviations, 15 December 2026\n\nAdded a two-column table of 18 abbreviations, units and the PACIFIC study name after Conclusions and before Research transparency. Its scope includes the main text and supplement. State symbols/Greek parameters remain defined as mathematical notation rather than clinical acronyms. A note distinguishes Kaplan-Meier (KM) from the K_M(t) model clock. Only abbreviations actually present in the manuscript/supplement are included; bibliography-only names are excluded.\n\nExpanded first abstract DOR/PFS/OS appearances, KM in Introduction and AI in its disclosure. Builder, Markdown and documentary verifier synchronized. Existing four scientific tables and all native equations were checked unchanged. The supplement and scientific computations are unchanged. A prior manuscript snapshot is retained in revisions/2026-12-15_abbreviations/before. The frozen submission archives remain historical versions.\n''')
print('Added 18-entry glossary and first-appearance definitions; existing scientific tables/math preserved.')
```
