## Supplementary material for "Synthetic Longitudinal Cohorts From Aggregate PACIFIC Data: Nonidentifiability and Conditional Uncertainty": COMPLETE_CODE: add_dynamic_models_discussion.py

```
"""Scoped discussion update, preserving original results, styles and bibliography order."""
from pathlib import Path
from lxml import etree
from copy import deepcopy
import hashlib,json,shutil,re
from docx import Document
from docx.text.paragraph import Paragraph
from docx.oxml import OxmlElement
from docx.oxml.ns import qn
from docx.opc.constants import RELATIONSHIP_TYPE as RT
ROOT=Path(__file__).resolve().parents[1]
BACKUP=ROOT/'revisions/2026-12-15_dynamic_individual_models/before'
OLD='The resulting cohorts are useful as conditional testbeds for checking temporal algorithms, endpoint definitions and sensitivity to unidentifiable structure. Their value lies in explicit assumptions, reproducible counterexamples and separate uncertainty components. Establishing clinical individual-level utility would require suitable longitudinal observations and an independent validation design.'
NEW=[
'The resulting cohorts could provide a methodological testbed for developing future dynamic individual models. Work in mechanistic immuno-oncology similarly distinguishes population-based virtual patients from models personalized to individual observations [12]. Within our framework, alternative generators could be used to benchmark sequential state estimation, updating after new observations, and prediction under deliberately varied response-survival dependence. Such experiments would evaluate algorithmic behavior under known simulated mechanisms, rather than establish predictive performance in real patients.',
'Digital-twin frameworks emphasize a connection to a specific physical counterpart, dynamic updating with new observations, predictive capability, and verification, validation and uncertainty quantification [13,14]. Our aggregate-calibrated cohorts provide no such patient-specific connection, and we have not implemented or evaluated sequential personalization. Progress toward a dynamic individual prototype would require longitudinal patient data, an explicit observation and updating model, and a prespecified prediction task evaluated on held-out future observations and independent patients. Claims about outcomes under alternative treatments would additionally require causal assumptions and supporting treatment-comparative evidence. The present contribution is a reproducible testing environment for that development; clinical individual-level utility remains unestablished.'
]
REFS=[
 dict(text='Wang H, Arulraj T, Ippolito A, Popel AS. From virtual patients to digital twins in immuno-oncology: lessons learned from mechanistic quantitative systems pharmacology modeling. npj Digit Med. 2024;7:189.',url='https://doi.org/10.1038/s41746-024-01188-4'),
 dict(text='National Academies of Sciences, Engineering, and Medicine. Foundational Research Gaps and Future Directions for Digital Twins. Washington, DC: The National Academies Press; 2024.',url='https://doi.org/10.17226/26894'),
 dict(text='Katsoulakis E, Wang Q, Wu H, et al. Digital twins for health: a scoping review. npj Digit Med. 2024;7:77.',url='https://doi.org/10.1038/s41746-024-01073-0')
]
paths=['documents/MANUSCRIPT_DRAFT_EN.docx','documents/MANUSCRIPT_DRAFT_EN.md','tools/build_manuscripts.py','tools/verify_manuscripts.py','reports/REFERENCE_REGISTER.json','reports/verification.json','reports/CLAIM_LEDGER.csv','SHA256SUMS.csv']
BACKUP.mkdir(parents=True,exist_ok=True)
manifest=[]
for rel in paths:
 p=ROOT/rel;q=BACKUP/rel
 if not p.exists():
  assert rel=='SHA256SUMS.csv'
  manifest.append(dict(path=rel,status='Missing in received phase5 directory; no manifest fabricated'))
  continue
 q.parent.mkdir(parents=True,exist_ok=True)
 if q.exists():assert p.read_bytes()==q.read_bytes(),'Existing snapshot differs; stop'
 else:shutil.copy2(p,q)
 manifest.append(dict(path=rel,sha256=hashlib.sha256(p.read_bytes()).hexdigest()))
(BACKUP.parent/'BEFORE_SHA256.json').write_text(json.dumps(manifest,indent=2))
path=ROOT/paths[0];doc=Document(path)
assert sum(p.text==OLD for p in doc.paragraphs)==1
original_tables=[t._tbl.xml for t in doc.tables]
original_math=[etree.tostring(x) for x in doc._element.body.xpath('.//m:oMath')]
anchor=next(p for p in doc.paragraphs if p.text==OLD)
# Preserve both paragraph and character properties on replacement.
runprops=deepcopy(anchor.runs[0]._r.rPr) if anchor.runs and anchor.runs[0]._r.rPr is not None else None
for child in list(anchor._p):
 if child.tag!=qn('w:pPr'):anchor._p.remove(child)
r=anchor.add_run(NEW[0])
if runprops is not None:r._r.insert(0,deepcopy(runprops))
p2=deepcopy(anchor._p)
for child in list(p2):
 if child.tag!=qn('w:pPr'):p2.remove(child)
anchor._p.addnext(p2);r=Paragraph(p2,anchor._parent).add_run(NEW[1])
if runprops is not None:r._r.insert(0,deepcopy(runprops))
lastref=next(p for p in doc.paragraphs if p.text.startswith('11. AstraZeneca.'))
previous=lastref._p
for i,ref in enumerate(REFS,12):
 elem=deepcopy(lastref._p)
 for child in list(elem):
  if child.tag!=qn('w:pPr'):elem.remove(child)
 previous.addnext(elem);q=Paragraph(elem,lastref._parent)
 rr=q.add_run(f'{i}. '+ref['text']+' ')
 if lastref.runs and lastref.runs[0]._r.rPr is not None:rr._r.insert(0,deepcopy(lastref.runs[0]._r.rPr))
 link=OxmlElement('w:hyperlink');link.set(qn('r:id'),q.part.relate_to(ref['url'],RT.HYPERLINK,is_external=True));rr=OxmlElement('w:r')
 rp=OxmlElement('w:rPr');sz=OxmlElement('w:sz');sz.set(qn('w:val'),'18');rp.append(sz);color=OxmlElement('w:color');color.set(qn('w:val'),'2E74B5');rp.append(color);rr.append(rp)
 tt=OxmlElement('w:t');tt.text=ref['url'];rr.append(tt);link.append(rr);q._p.append(link);previous=elem
assert original_tables==[t._tbl.xml for t in doc.tables]
assert original_math==[etree.tostring(x) for x in doc._element.body.xpath('.//m:oMath')]
doc.save(path)
# Keep the readable source and reproducible builder synchronized without rebuilding the supplement.
md=ROOT/'documents/MANUSCRIPT_DRAFT_EN.md';text=md.read_text();assert text.count(OLD)==1;text=text.replace(OLD,'\n\n'.join(NEW))
reftext='\n\n'.join(f'{i}. '+ref['text']+' '+ref['url'] for i,ref in enumerate(REFS,12))
text=text.replace('\n\nFigure 1.', '\n\n'+reftext+'\n\nFigure 1.',1);md.write_text(text)
p=ROOT/'tools/build_manuscripts.py';s=p.read_text();assert s.count('p(m,'+repr(OLD)+')')==1
s=s.replace('p(m,'+repr(OLD)+')','\n'.join('p(m,'+repr(t)+')' for t in NEW))
marker="(ROOT/'reports/REFERENCE_REGISTER.json').write_text"
s=s.replace(marker,'REFS.extend('+repr(REFS)+')\n'+marker,1);p.write_text(s)
p=ROOT/'reports/REFERENCE_REGISTER.json';base=json.loads(p.read_text());assert len(base)==11;p.write_text(json.dumps(base+REFS,indent=2,ensure_ascii=False))
p=ROOT/'tools/verify_manuscripts.py';s=p.read_text();assert 'citations==set(range(1,12))' in s and 'len(refs)==11' in s
s=s.replace('citations==set(range(1,12))','citations==set(range(1,15))').replace('len(refs)==11','len(refs)==14');p.write_text(s)
(ROOT/'documents/DISCUSSION_DYNAMIC_INDIVIDUAL_MODELS_EN.txt').write_text('DISCUSSION ADDITION - FUTURE DYNAMIC INDIVIDUAL MODELS\n\n'+'\n\n'.join(NEW)+'\n\nADDED REFERENCES\n\n'+reftext+'\n')
support=[
 dict(reference=12,url='https://www.nature.com/articles/s41746-024-01188-4',checked='2026-12-15',support='Published metadata and indexed full-text passages distinguish population virtual patients from individual-measurement-based, periodically updated digital twins.',access_note='Nature and PMC direct opening intermittently blocked; metadata and relevant passages verified in indexed publisher/PMC results. The arXiv precursor was identified but the published version is cited.'),
 dict(reference=13,url='https://www.nationalacademies.org/read/26894/chapter/4',checked='2026-12-15',support='Chapter 2, pp. 21-25: physical counterpart, dynamic updating, predictive capability, feedback and VVUQ; 2024 publication year confirmed by publisher and NCBI.'),
 dict(reference=14,url='https://www.nature.com/articles/s41746-024-01073-0',checked='2026-12-15',support='Definition and scope sections: individualized connection, real-world data for benchmarking/validation/updating, and distinction from simulation alone.')
]
(ROOT/'reports/DYNAMIC_MODELS_REFERENCE_SUPPORT.json').write_text(json.dumps(support,indent=2))
(ROOT/'reports/DYNAMIC_MODELS_CHANGELOG_2026-12-15.md').write_text('''# Discussion update, 15 December 2026\n\nReplaced the final generic Discussion paragraph with two focused English paragraphs on synthetic cohorts as a possible testbed for future dynamic individual models. Added references 12–14, preserving existing numbering. The proposed use of our generators to test sequential updating is an explicitly future methodological application, not an experiment already performed or a validated digital twin. Clinical individual validation and treatment-comparative causal evidence remain outstanding.\n\nThe current manuscript DOCX/Markdown, builder, reference register and expected bibliography size in the documentary verifier are synchronized. Original files are preserved under revisions/2026-12-15_dynamic_individual_models/before. All tables and native mathematics were checked unchanged before saving. No scientific data, generators, numerical outputs, supplement, provisional authors or highlights were edited. No scientific simulations are rerun for this editorial change.\n\nThe frozen submission ZIP has not been regenerated. The README mentions a phase-5 SHA256SUMS.csv, but that file is absent in the received working directory; this does not block the scoped editorial change. The new snapshot records its absence and supplies hashes for the files actually present. The edited manuscript and its new PDF should be used for further author review; submission packages will need rebuilding when the full revision is finalized. New reference support and focused editorial QA are recorded separately.\n''')
print('Discussion updated; three verified references added. Snapshot:',BACKUP)
```
