## Supplementary material for "Synthetic Longitudinal Cohorts From Aggregate PACIFIC Data: Nonidentifiability and Conditional Uncertainty": COMPLETE_CODE: build_manuscripts.py

```
"""Draft the second scientific manuscript and supplement from frozen outputs."""
from pathlib import Path
import csv,json,re
import numpy as np
from doc_helpers import *
TITLE='Synthetic Longitudinal Cohorts From Aggregate PACIFIC Data: Nonidentifiability and Conditional Uncertainty'
def read(phase,name):return list(csv.DictReader((ROOT/f'data/{phase}/{name}').open()))
def n(x,d=2):return f'{float(x):.{d}f}'
P3=read('phase3','cohort_metrics.csv');P4=read('phase4','structural_cohort_metrics.csv')
A={(r['scenario_id'],r['metric']):float(r['value']) for r in read('phase4','structural_analytical.csv')}
V={r['metric']:r for r in read('phase4','variance_decomposition.csv')}
FAM=read('phase4','parameter_family_summaries.csv');F={r['family']:r for r in FAM if r['conditioning']=='joint_certified' and r['metric']=='RM_R'}
AUDIT=json.loads((ROOT/'data/phase4/parameter_audit.json').read_text());INDEP=json.loads((ROOT/'data/phase4/independent_verification.json').read_text())
TRUTH=json.loads((ROOT/'data/phase3/verification.json').read_text())['analytical_reference']
DEPN=read('phase3','dependence_comparison.csv');DR={(r['mechanism'],r['metric']):r for r in DEPN}
LABELS={'age_clock':'Age-clock generator','transport_response_first':'Response-first death transport','transport_nonresponse_first':'No-documented-response-first death transport'}
REFS=[
 dict(text='Antonia SJ, Villegas A, Daniel D, et al. Durvalumab after chemoradiotherapy in stage III non-small-cell lung cancer. N Engl J Med. 2017;377:1919-1929.',url='https://doi.org/10.1056/NEJMoa1709937'),
 dict(text='Spigel DR, Faivre-Finn C, Gray JE, et al. Five-year survival outcomes from the PACIFIC trial: durvalumab after chemoradiotherapy in stage III non-small-cell lung cancer. J Clin Oncol. 2022;40:1301-1311.',url='https://doi.org/10.1200/JCO.21.01308'),
 dict(text='Guyot P, Ades AE, Ouwens MJNM, Welton NJ. Enhanced secondary analysis of survival data: reconstructing the data from published Kaplan-Meier survival curves. BMC Med Res Methodol. 2012;12:9.',url='https://doi.org/10.1186/1471-2288-12-9'),
 dict(text='Moya-Martínez D, Blanco Velázquez C, Mayol J. Generation of synthetic surgical cohorts from published aggregate data using a large language model: a preliminary study. Surg Innov. 2026. Published online.',url='https://doi.org/10.1177/15533506261517474'),
 dict(text='Alarid-Escudero F, MacLehose RF, Peralta Y, Kuntz KM, Enns EA. Nonidentifiability in model calibration and implications for medical decision making. Med Decis Making. 2018;38:810-821.',url='https://doi.org/10.1177/0272989X18792283'),
 dict(text='Temkin NR. An analysis for transient states with application to tumor shrinkage. Biometrics. 1978;34:571-580.',url='https://pubmed.ncbi.nlm.nih.gov/571291/'),
 dict(text='Huang B, Tian L, Talukder E, Rothenberg M, Kim DH, Wei LJ. Evaluating treatment effect based on duration of response for a comparative oncology study. JAMA Oncol. 2018;4:874-876.',url='https://doi.org/10.1001/jamaoncol.2018.0275'),
 dict(text='Daletzakis A, Roes KCB, Jonker MA. Estimation of the restricted mean duration of response (RMDoR) in oncology. Pharm Stat. 2025;24:e2468.',url='https://doi.org/10.1002/pst.2468'),
 dict(text='Morris TP, White IR, Crowther MJ. Using simulation studies to evaluate statistical methods. Stat Med. 2019;38:2074-2102.',url='https://doi.org/10.1002/sim.8086'),
 dict(text='Woods B, Sideris E, Palmer S, Latimer N, Soares M. NICE DSU Technical Support Document 19: Partitioned Survival Analysis for Decision Modelling in Health Care: A Critical Review. 2017.',url='https://sheffield.ac.uk/sites/default/files/2022-02/TSD19-Partitioned-Survival-Analysis-final-report.pdf'),
 dict(text='AstraZeneca. PACIFIC (D4191C00001), EudraCT 2014-000336-42. Duration-of-response endpoint definition. EU Clinical Trials Register. Accessed 13 December 2026.',url='https://www.clinicaltrialsregister.eu/ctr-search/trial/2014-000336-42/results')]
REFS.extend([{'text': 'Wang H, Arulraj T, Ippolito A, Popel AS. From virtual patients to digital twins in immuno-oncology: lessons learned from mechanistic quantitative systems pharmacology modeling. npj Digit Med. 2024;7:189.', 'url': 'https://doi.org/10.1038/s41746-024-01188-4'}, {'text': 'National Academies of Sciences, Engineering, and Medicine. Foundational Research Gaps and Future Directions for Digital Twins. Washington, DC: The National Academies Press; 2024.', 'url': 'https://doi.org/10.17226/26894'}, {'text': 'Katsoulakis E, Wang Q, Wu H, et al. Digital twins for health: a scoping review. npj Digit Med. 2024;7:77.', 'url': 'https://doi.org/10.1038/s41746-024-01073-0'}])
REFS.extend([
 dict(text='Puccetti G, Wang R. Extremal dependence concepts. Stat Sci. 2015;30:485-517.',url='https://doi.org/10.1214/15-STS525'),
 dict(text='Putter H, van Houwelingen HC. Understanding landmarking and its relation with time-dependent Cox regression. Stat Biosci. 2017;9:489-503.',url='https://doi.org/10.1007/s12561-016-9157-9'),
 dict(text='Luo X, Tham YC, Giuffrè M, et al. Reporting guideline for the use of Generative Artificial intelligence tools in MEdical Research: the GAMER Statement. BMJ Evid Based Med. 2025;30:390-400.',url='https://doi.org/10.1136/bmjebm-2025-113825')])
REV=ROOT/'analysis/reviewer_revision_2026-12-15/outputs'
def revcsv(name):return list(csv.DictReader((REV/name).open()))
COR=revcsv('correlation_summary.csv');LM=revcsv('landmark_summary.csv');QMC=revcsv('predictive_quantile_MC_error.csv')
AV=json.loads((REV/'analytic_variance_summary.json').read_text());FIVE=json.loads((REV/'fivepoint_summary.json').read_text())
def remap_citations(doc,mapping):
 pattern=r'\[([1-9]\d*(?:,[1-9]\d*)*)\]'
 def change(value):return re.sub(pattern,lambda match:'['+','.join(str(mapping[int(x)]) for x in match[1].split(','))+']',value)
 TEXT[:]=[change(value) for value in TEXT]
 paragraphs=list(doc.paragraphs)
 for t in doc.tables:
  for row in t.rows:
   for cell in row.cells:paragraphs.extend(cell.paragraphs)
 for paragraph in paragraphs:
  for run in paragraph.runs:
   updated=change(run.text)
   if updated!=run.text:run.text=updated

(ROOT/'reports/REFERENCE_REGISTER.json').write_text(json.dumps(REFS,indent=2,ensure_ascii=False))

m=base(TITLE,'Methodological simulation study')
heading(m,'Abstract')
p(m,'Background: Published oncology summaries describe marginal outcomes but usually do not identify their joint patient histories. We studied which synthetic longitudinal cohorts can reproduce aggregate PACIFIC reference outcomes and which associations remain dependent on assumptions.')
p(m,'Methods: We specified a survival accounting model and a response generator based on duration of response (DOR) using published durvalumab-arm summaries, with documented-response counts expressed per 476 randomized patients. Cohorts contained exactly 443 measurable-disease labels eligible for represented documented response. We compared an age-clock generator with two restricted death-time transports, audited 15,000 archived partial-parameter draws, and evaluated onset, DOR-onset, eligibility-risk and direct-death alternatives. A nested experiment used 200 parameter draws and 20 cohorts of 476 per draw to separate patient-sampling and parameter variation. Structures were not assigned probabilities. Post-review analyses examined assumed landmark correlations, predictive-quantile Monte Carlo error, a month-12 landmark and a separate five-point reconstruction.')
p(m,f'Results: The continuous reference gave 10.16 restricted response months per randomized patient over 60 months. In 1,000 paired cohorts, identical response, DOR, progression-free survival (PFS) and overall survival (OS) marginals coexisted with mean fractions alive at month 60 among virtual responders of 65.9%, 52.4% and 93.0%. Eleven comparison configurations were feasible; three additional stress cases failed. Chosen onset scenarios gave 9.50-10.95 response months. Under the basal structure and primary partial-parameter family, finite-cohort sampling and parameters contributed {n(V["RM_R"]["patient_variance_percent"],1)}% and {n(V["RM_R"]["parameter_variance_percent"],1)}% of response-time predictive variance. Direct-death fractions of 0, 0.25 and 0.50 preserved the reference survival curves at point parameters, while feasibility changed across parameter draws.')
p(m,'Conclusions: Aggregate-compatible generators can be numerically verified while leaving individual associations and event pathways unidentified. Synthetic PACIFIC cohorts provide conditional methodological testbeds; matching marginal targets does not establish clinical trajectory fidelity or causal effects. Uncertainty ranges depend on unobserved landmark covariance, and a five-point reconstruction changes direct-death feasibility.')
p(m,'Keywords: synthetic cohorts; aggregate data; nonidentifiability; multistate models; probability of being in response; conditional uncertainty')
m.add_page_break();heading(m,'1. Introduction')
p(m,'The durvalumab arm of PACIFIC provides long-term survival and response summaries for patients with unresectable stage III non-small-cell lung cancer after chemoradiotherapy [1,2]. These summaries describe different endpoints and populations: overall survival (OS) and progression-free survival (PFS) refer to randomized patients, whereas response rates and duration of response (DOR) use response-specific denominators and time origins. They do not reveal which individual experienced each event or how these events were associated.')
p(m,'Methods that reconstruct event records from published Kaplan-Meier (KM) curves support secondary analysis of individual survival endpoints [3]. Joint response, progression and death histories require additional temporal and dependence assumptions. A recent aggregate-only surgical synthesis study also illustrated that reproducing many tabular characteristics can coexist with important procedural and mortality discrepancies [4]. For longitudinal oncology synthesis, numerical agreement with available summaries and the identifiability of patient-level structure are separate questions.')
p(m,'Nonidentifiability in calibrated health models is established: different parameterizations can fit the same targets [5]. Probability of being in response (PBIR) and population response-time summaries also have an established literature [6,7], including attention to restricted duration and scheduled assessments [8]. Multiple joint distributions with fixed marginals and rearrangement-based dependence constructions are established concepts [15]. The contribution here is a constrained longitudinal case study: we implement temporally coherent generators, exhibit distinct joint histories with the same marginal targets, and separate finite-cohort variation from partial parameter uncertainty and structural sensitivity.')
p(m,'We ask three questions. Can cohorts of 476 reproduce a fully specified aggregate reference without forcing individual counts? Which response-survival associations or death pathways remain variable when marginal curves are preserved? How much does a realized cohort mean vary because of its patient composition, the chosen parameter distribution and alternative structures? The study evaluates conditional mathematical constructions and software, using PACIFIC as an illustrative single-arm setting.')
heading(m,'2. Methods')
heading(m,'2.1 Design, evidence and estimands',2)
p(m,'We organized the experiments by aims, data-generating mechanisms, estimands, methods and performance measures [9]. Published inputs were the randomized durvalumab denominator (476), measurable-disease denominator (443), initial and mature response counts (126 and 132), paired OS/PFS landmarks, and conditional DOR survival [1,2]. The mature response summary includes unconfirmed responses. Table 1 separates evidence, conditional identification, assumptions and generated quantities; Supplementary Tables S1-S2 provide the numerical inputs and available pointwise intervals.')
table(m,'Table 1. Evidence and modeling status',['Element','Status and use'],[
 ['476 randomized; 443 measurable; 126/132 responses; OS/PFS and DOR summaries','Published aggregate evidence; endpoint-specific denominators and time origins retained'],
 ['Interval survival rates and DOR hazards','Calculated/identifiable only within the selected topology, segmentation and interpolation'],
 ['Response onset, DOR-onset dependence, eligibility risks and death routing','Structural assumptions varied in explicit scenarios'],
 ['Synthetic histories, occupancies, restricted times and associations','Model-generated results; not recovered trial records'],
 ['Parameter ranges and cohort predictive ranges','Conditional summaries of different quantities; not confidence intervals']],[2.25,4.25])
p(m,'Time zero was randomization and the horizon 60 months. The primary response estimand was restricted mean documented-response time per randomized patient, including zero response time for those who never respond. Exact masses 126/476 and 132/476 defined the reference onset subdistribution. Patients outside the measurable denominator had no represented documented response; biological nonresponse was not established. We generated exactly 443 measurable-disease labels per cohort and did not impose equal survival between the complete eligibility subgroups.')
p(m,'DOR began at first documented response and ended at progression or death without prior progression [11]. Censoring was not an event. OS/PFS were calibrated at 12, 24 and 36 months; 48 and 60 months were reserved for same-cohort extrapolation checks. Matching calibration endpoints was imposed by construction, and the later checks were not external validation.')
heading(m,'2.2 Aggregate reference and response-age construction',2)
p(m,'The survival reference used progression-free (PF), alive after a modeled PFS event (P), and death (D), starting in PF. Piecewise rates changed at months 12 and 24, with the final rate pair maintained to month 60. The total PF-exit rate was obtained from PFS ratios; an effective P-to-D rate was solved to the paired OS endpoint. The absence of direct PF-to-D death in the basal reference was an accounting closure, not an observed clinical restriction. PFS=PF and OS=PF+P; the rates did not identify clinical progression incidence or post-progression mortality.')
p(m,'We represented response onset by a subdistribution F_R and DOR survival conditional on onset u. The basal onset density was constant from months 2 to 12 with mass 126/476 and from 12 to 24 with additional mass 6/476. These calendar anchors and nesting across cuts were assumptions. DOR was exponentially interpolated over response-duration intervals; its basal curve was onset-invariant. Marginal occupancies followed the PBIR and partitioned-survival interpretation [6,7,10]:')
eq(m,['R(t) = ',integral('0','t',[sub('S','DOR'),'(t−u|u) d',sub('F','R'),'(u)']),',   C(t) = PF(t)−R(t).'],'R(t)=integral_0^t S_DOR(t-u|u)dF_R(u); C(t)=PF(t)-R(t).')
p(m,'The response-ending flow E_R was the corresponding convolution with the conditional DOR event density. Residual control-state flow was G_C=lambda PF−E_R. A no-return response mechanism required C≥0 and G_C≥0; occupancy nonnegativity alone was insufficient. Eligibility was enforced by C_U for patients outside the measurable denominator and C_M=C−C_U. With gamma=G_C/C and a selected multiplier xi, C_U=(33/476)exp(−xi times the cumulative gamma hazard). Eligible response entry had hazard f/C_M; the eligible control-exit hazard was (G_C−xi gamma C_U)/C_M. All required masses and hazards were checked before simulation.')
p(m,'Trajectories were generated by inversion of integrated calendar hazards, retaining residual hazard budgets across knots. A response draw started a duration clock; its ending event was its first PFS event. Atoms in onset were implemented as jumps of eligible mass, not infinite-rate approximations. The construction preserves R and PF by their flow balances; P and D then follow the selected death mechanism. Equations and sufficient interval bounds are given in Supplementary Methods S2-S3.')
heading(m,'2.3 Constructive alternatives with matched marginals',2)
p(m,'First, we generated age-clock cohorts and reassigned their finite death times without replacement, allowing assignment only to an individual already in P. Binary-priority transports favored either individuals with prior documented response or those without it. Random priorities resolved within-group choices. Both used the same onset, DOR and first-PFS histories and the same multiset of deaths. Thus all marginal occupancies and restricted state times were preserved in each paired cohort. The transports were retrospective cohort constructions and introduced dependence between records; their extremes were conditional on the fixed histories and cost, not universal bounds over all possible joint laws.')
p(m,'Second, we constructed a prospective family with direct death from PF. Let PF_0 and P_0 denote the basal trajectories, and select rho as an assumed fraction of total death flow occurring directly from PF. Set')
eq(m,[sub('δ','ρ'),'(t) = ',frac(['ρ ',sub('μ','0'),'(t)',sub('P','0'),'(t)'],[sub('PF','0'),'(t)']),',   ',sub('μ','ρ'),'(t) = (1−ρ)',sub('μ','0'),'(t).'],'delta_rho(t)=rho*mu_0(t)*P_0(t)/PF_0(t); mu_rho(t)=(1-rho)*mu_0(t).')
p(m,'The PF-to-P rate became lambda_0−delta_rho. These rates preserve the basal PF and P differential equations, hence OS/PFS, whenever nonnegative. At a first PFS event, routing to direct death used kappa=delta_rho/lambda_0; otherwise the patient entered P with death rate mu_rho. A direct death ending response was also its DOR event. The admissible rho limit was obtained from both sides of calendar-rate changes; it applied to this family and reference, not to the true proportion of clinical deaths without progression.')
heading(m,'2.4 Structural sensitivities',2)
p(m,'We evaluated 14 declared configurations: basal onset; onset from month 5; all responses at month 12 or month 2; assumed scheduled visits; two DOR-onset dependence alternatives; eligibility multipliers xi=0.5 or 2; direct-death fractions rho=0.25 or 0.50; and three stress cases. The DOR dependence alternatives changed early/late conditional curves while preserving their weighted latent marginal curve exactly; observational equivalence of a pooled Kaplan-Meier estimator was checked separately. Cohort generation remained prospective in these sensitivities. The retrospective transports served a separate constructive comparison. Structures received no probability weights and were not pooled into a global uncertainty distribution.')
heading(m,'2.5 Partial parameter uncertainty and nested cohort experiment',2)
p(m,'We audited 3,000 archived accepted draws in each of five joint input-sampling families. The primary family used Dirichlet(126.5,6.5,311.5) among measurable patients for assumed initial/additional/never-response categories, scaled by 443/476. Six OS/PFS calibration landmarks had been sampled independently on the logit scale using pointwise intervals. Alternative constructions used common beta quantiles, an assumed overlap category, independent ordered beta draws, and a nested occupancy-only comparator. These constructions did not recover missing covariance or verify nesting. DOR remained fixed in the parameter experiment. Complete laws and rejection conditioning are specified in Supplementary Methods S7.')
p(m,'Every archived draw was rechecked with continuous response convolution, residual PFS-event flow and eligible control mass. Observed infeasibility and unresolved conservative bounds were recorded separately; no parameters were repaired. A nested experiment selected 200 primary-family candidates without replacement before simulation and generated 20 cohorts of 476 per resolved draw. Candidates were not replaced after failure. The predictive variance decomposition was')
eq(m,['Var(Y) = ',sub('E','θ'),'[Var(Y|θ)] + ',sub('Var','θ'),'[E(Y|θ)].'],'Var(Y)=E_theta Var(Y|theta)+Var_theta E(Y|theta).')
p(m,'The within-parameter component was estimated from replicate variances. The between-parameter component used analytic means across the full 3,000-draw empirical primary family when all selected candidates resolved. Predictive percentiles used the 4,000 nested cohort outcomes. These were conditional predictive summaries, distinct from partial ranges for a population mean and from confidence or calibrated posterior intervals. The variance shares applied only to the basal structure and primary family. Post-review precision checks derived the response-time second moment with fixed measurable-stratum counts and used 3,000 whole-outer-cluster bootstrap replicates to assess predictive-quantile Monte Carlo error. Additional assumed Gaussian correlation scenarios on the six calibration logit landmarks retained 3,000 continuously certified draws each; they used only months 12, 24 and 36 and did not estimate trial covariance. A separate five-point reconstruction used months 48 and 60 for fitting and therefore supplied no independent check at those points. Before generating landmark results, month 12 was fixed as the first calibration endpoint and end of the initial assumed onset interval [16].')
heading(m,'2.6 Computational verification and observation',2)
p(m,'The survival engine was checked with 1,000,000 individuals and 1,000 cohorts. The age-clock/transport comparison used 952,000 individuals and 1,000 paired cohorts, preserving the 443/476 ratio exactly. Each feasible structural sensitivity used 476,000 individuals and 250 cohorts. Recorded child random streams separated components and replicates. Checks included matrix-exponential propagation and integrals, independent response quadrature, mass balances, time order, eligibility, support constraints and exported records. Monte Carlo thresholds used familywise alpha=0.001 with the documented Bonferroni allocation; binomial checks and normal approximations were distinguished.')
p(m,'Observation used administrative censoring at calendar month 60, not a reconstruction of actual PACIFIC visits or heterogeneous follow-up. Auxiliary latent durations allowed a DOR check through duration 60; observed DOR could not reach that support when response began from month 2. Numerical verification assessed the chosen mechanisms, not fidelity to unavailable individual trial histories.')
p(m,'A post hoc observation-layer diagnostic, added during manuscript integration without refitting parameters, regenerated the basal and two onset-dependent DOR scenarios using their frozen large-N streams. We compared latent DOR survival with the large-sample pooled product-limit curve under the specified calendar censoring. This check addressed a separate observational target; it did not reproduce the trial follow-up process (Supplementary Methods S10).')
heading(m,'3. Results')
heading(m,'3.1 Reference coherence and remaining discrepancy',2)
p(m,'The continuous reference gave restricted times of 10.157591 months in documented response, 18.449019 in C, 10.707280 in P and 20.686109 in D, summing to 60. Response represented 35.5% of modeled PF time. This was a cohort-wide response-time estimand, not DOR conditional on responding. The corresponding 60-month OS and PFS were 42.52% and 30.90%, versus published 42.9% and 33.1%. Simulation reproduced the reference and retained its PFS shortfall; it did not recalibrate to the reserved landmarks. The published pointwise 95% PFS interval at month 60 was 28.0-38.2%, containing the reference prediction; this contextualizes the 2.20-percentage-point shortfall but does not establish global fit. A separate five-point reconstruction fitted all later points, retained 10.157591 response months by construction and changed the direct-death cap to 0.235086, making rho=0.25 and 0.50 infeasible in that reconstruction (Supplementary Methods S12).')
p(m,'All large-N and replicate-mean checks passed for the declared feasible experiments. Independent matrix checks covered 15,000 parameter draws, with maximum calibration error 2.2×10⁻¹³ and maximum integral discrepancy 1.3×10⁻¹¹ months. The complete verification summaries and Monte Carlo standard errors are supplied in the supplement. Agreement with the analytic reference established implementation consistency.')
heading(m,'3.2 Same marginal trajectories, different response-survival associations',2)
p(m,'The two transports preserved all marginal estimands of each of the 1,000 age-clock cohorts. However, the mean within-cohort fraction alive at month 60 among virtual patients assigned response was 65.88% under the age-clock generator, 52.44% under response-first death transport and 93.04% under no-documented-response-first transport (Table 2; Figure 1). The group was defined retrospectively by response before the assumed month-24 limit. These were model-generated associations subject to response selection and immortal time, not response effects or observed PACIFIC subgroup survival.')
rows=[]
for mode,label in LABELS.items():
 subset=[r for r in P3 if r['mechanism']==mode]
 rows.append([label,n(100*np.mean([float(r['OS_60']) for r in subset])),n(100*np.mean([float(r['PFS_60']) for r in subset])),n(100*float(DR[mode,'response_alive_fraction_60']['mean']))])
table(m,'Table 2. Paired cohorts with the same marginal outcomes',['Construction','Mean OS at 60, %','Mean PFS at 60, %','Alive at 60 among virtual responders, %'],rows,[2.2,1.15,1.15,2.0])
p(m,'Values average 1,000 within-cohort proportions. The three constructions share all onset/DOR/PFS histories and the death-time multiset in each paired replicate; 131.686 responders per cohort were generated on average, rather than forced to 132. Conditional transport extrema apply to these histories and the binary priority objective. The shared empirical OS/PFS means differ from the analytic 42.52%/30.90% because the table averages finite simulated cohorts; original Monte Carlo mean checks passed. These checks concern numerical reproduction, not clinical fit.')
p(m,'In a complementary month-12 landmark analysis, virtual patients were required to be alive and PF, with response classified using onset known by month 12 [16]. The mean fractions alive at month 60 among those with known response were 70.64%, 56.93% and 93.71% for the same three constructions; among those without known response they were 70.92%, 63.75% and 56.40%. The population at risk and classification were identical across paired constructions. This changes the estimand and avoids defining response by a future event, but the transports remain retrospective and these associations remain noncausal (Supplementary Table S18).')
heading(m,'3.3 Finite-cohort variation and partial parameter variation',2)
p(m,f'All 3,000 primary-family draws supported the basal joint mechanism. The occupancy-only comparator had 883 flow-incompatible draws, leaving 2,117 certified. No conservative-bound cases remained unresolved. Under the primary family, the continuous partial range for population mean response time was {n(F["nested_jeffreys"]["P2_5"])}-{n(F["nested_jeffreys"]["P97_5"])} months; it was conditional on the sampling law, fixed DOR/onset and feasibility selection.')
p(m,f'The nested experiment resolved all 200 candidates and produced 4,000 cohorts. Patient composition contributed {n(V["RM_R"]["patient_variance_percent"],1)}% and parameters {n(V["RM_R"]["parameter_variance_percent"],1)}% of response-time predictive variance (Table 3). The corresponding cohort predictive range was {n(V["RM_R"]["nested_predictive_P2_5"])}-{n(V["RM_R"]["nested_predictive_P97_5"])} months. It described a realized virtual cohort mean, not uncertainty in the same quantity as the population-mean partial range (Figure 2).')
table(m,'Table 3. Conditional predictive variance shares under the basal structure',['Outcome','Patient-sampling share, %','Partial-parameter share, %'],[[label,n(V[k]['patient_variance_percent'],1),n(V[k]['parameter_variance_percent'],1)] for k,label in [('RM_R','Restricted response time'),('OS_60','60-month OS'),('PFS_60','60-month PFS')]],[2.6,1.95,1.95])
p(m,'The patient variance of response time was estimated as 0.7764 months² and the parameter component as 0.5493 months². Structural uncertainty was excluded from these shares because no probability distribution over structures was justified. The decomposition was not generalized to the other parameter families. An analytic second-moment check gave a patient variance of 0.7642 months² and a patient share of 58.2%, close to the simulated 58.6%; the original estimate is retained. The response-time predictive endpoints had approximate cluster-bootstrap Monte Carlo standard errors of 0.078 and 0.085 months. The 200 selected conditional means averaged 10.2735 months versus 10.1767 across all 3,000 draws (selection standard error 0.0506); this finite-subset shift does not establish biased selection. Supplementary Methods S13 distinguishes these numerical errors from scientific uncertainty.')
p(m,'Assumed temporal logit correlations of 0, 0.5 and 0.9, with additional endpoint correlation scenarios, changed the 60-month survival ranges and acceptance fractions. With endpoint correlation zero, the OS partial range narrowed from 33.53-52.28% at temporal correlation zero to 38.17-47.65% at 0.9; corresponding response-time ranges were 8.71-11.63 and 8.79-11.64 months. Acceptance rose from 67.3% to 95.9%. These are fresh sensitivity samples rather than replacements for the archived primary draws. The effect is metric-specific: correlation need not narrow every restricted-time distribution, and feasibility conditioning also induces dependence (Supplementary Methods S14).')
heading(m,'3.4 Structural sensitivity and conditional feasibility',2)
p(m,'All 11 comparison configurations were certified, while three additional extreme stress configurations failed. These counts describe the declared design, not a general success rate. Chosen response-onset alternatives gave 9.50-10.95 restricted response months (Table 4; Figure 3). Onset-DOR perturbations preserved the latent pooled DOR curve and the onset distribution but changed response time by ±0.024651 months in the selected two-group family. This small change reflected the chosen perturbation and the small late-response mass; it did not bound all possible dependence structures.')
timing=[('baseline','Basal onset'),('onset_5','Onset from month 5'),('all_at_12','All mature responses at month 12'),('earliest_2','All mature responses at month 2'),('scheduled','Assumed scheduled visits'),('late_DOR_shorter','Shorter late-onset DOR, same pooled DOR'),('late_DOR_longer','Longer late-onset DOR, same pooled DOR')]
table(m,'Table 4. Selected continuous response-time sensitivities',['Structural scenario','Restricted response time, months'],[[label,n(A[sid,'RM_R'],4)] for sid,label in timing],[4.4,2.1])
p(m,'Eligibility-risk changes altered modeled subgroup PFS while retaining whole-cohort PFS. Direct-death fractions rho=0, 0.25 and 0.50 also retained the reference OS/PFS by construction. The point-reference cap was rho=0.524658, active just after month 24. A rho=0.50 pathway was compatible with only 1,144 of the 3,000 primary parameter draws, so imposing that pathway would add parameter conditioning. Compatibility counts were not interpreted as clinical probabilities.')
p(m,'Three stress configurations were infeasible: rho=0.75 required a negative PF-to-P rate at the point reference; xi=20 required a negative eligible control-exit hazard; and assigning all responses at month 48 produced negative residual PFS flow despite nonnegative occupancies. These failures concerned the selected constructions, not universal clinical impossibility. Causes of PFS events and subgroup risks remained assigned assumptions.')
p(m,'The post hoc observation diagnostic recovered all frozen latent DOR values. Under onset-dependent DOR, administrative censoring was informative for the pooled duration distribution: at duration 48 months, the two large-sample product-limit curves differed from the latent 53.0% target by +0.0493 and -0.0503 percentage points. At duration 54, an interpolated rather than published target, offsets were +0.0652 and -0.0667 points. Duration-60 observed DOR was not estimable. These constructions therefore preserve latent targets, without establishing full observed-KM equivalence. The paired death transports leave onset, duration and censoring unchanged, so their observed DOR is identical within each paired cohort.')
heading(m,'4. Discussion')
p(m,'The main result is constructive nonidentifiability. A temporally coherent generator can reproduce specified aggregate targets, while alternative joint allocations retain those targets and change patient-level associations. The transport comparison establishes this within paired finite cohorts; the direct-death family establishes it for complete reference survival curves. These are complementary demonstrations, rather than competing estimates of what happened to PACIFIC participants.')
p(m,'The distinction matters when synthetic records are used to develop longitudinal methods. Marginal agreement is a necessary implementation check, but it does not identify a response-survival association or the causal effect of responding. Retrospective response groups are selected by future events and survival until response. Likewise, an effective post-PFS death rate under an accounting closure cannot be relabeled as observed post-progression mortality. The direct-death construction makes that ambiguity explicit without improving or changing the marginal fit.')
p(m,'The response-age mechanism also separates the PBIR estimand from its identification. Population response time is established conceptually [6,7]; its reconstruction here depends on assumed onset and onset-DOR dependence. Even preserving the marginal onset and DOR distributions does not guarantee the same R(t). Changing only death routing or eligibility allocation leaves R unchanged by design and therefore supplies no independent evidence of response-time robustness. The onset envelope and the limited DOR perturbations are scenario results, not sharp identification bounds.')
p(m,'The nested experiment clarifies two additional distinctions. A small virtual cohort fluctuates even with known parameters. A partial parameter distribution adds variation in its population mean. Their combination predicts a cohort-level quantity under a chosen structure; it does not give a confidence interval for the trial mean. The archived parameter families reflect different joint constructions and category priors, and their rejection rules alter retained distributions. Missing covariance and DOR interval uncertainty are not supplied by producing more synthetic patients. The added correlation scenarios show material dependence of survival uncertainty on the assumed joint input law; they do not recover the trial covariance. The five-point reconstruction improves agreement at fitted endpoints but also changes direct-death feasibility. Neither observation is resolved by the stability of response time, which is held fixed by unchanged response inputs.')
p(m,'Several limitations determine scope. This is a single-arm, single-trial methodological case study using a sparse calibrated reference rather than the full joint trial likelihood. The held final hazard underestimates 60-month PFS. Response onset is not observed, DOR uncertainty was not propagated, and conditional dependence alternatives are not exhaustive. Censoring is administrative and actual assessment schedules are not reconstructed; interval-censoring issues remain relevant [8]. The post hoc diagnostic shows that matching a latent DOR mixture is insufficient to match an observed pooled Kaplan-Meier curve when onset-dependent duration induces informative censoring. Its small offsets in the chosen examples do not establish this property for other joint laws or describe actual PACIFIC censoring bias. Direct-death caps and transport extrema apply only to their specified families. Individual clinical realism, downstream prediction and external trajectory validity were not tested. No causal comparison with placebo or clinical digital-twin validation follows from these experiments.')
p(m,'The resulting cohorts could provide a methodological testbed for developing future dynamic individual models. Work in mechanistic immuno-oncology similarly distinguishes population-based virtual patients from models personalized to individual observations [12]. Within our framework, alternative generators could be used to benchmark sequential state estimation, updating after new observations, and prediction under deliberately varied response-survival dependence. Such experiments would evaluate algorithmic behavior under known simulated mechanisms, rather than establish predictive performance in real patients.')
p(m,'Digital-twin frameworks emphasize a connection to a specific physical counterpart, dynamic updating with new observations, predictive capability, and verification, validation and uncertainty quantification [13,14]. Our aggregate-calibrated cohorts provide no such patient-specific connection, and we have not implemented or evaluated sequential personalization. Progress toward a dynamic individual prototype would require longitudinal patient data, an explicit observation and updating model, and a prespecified prediction task evaluated on held-out future observations and independent patients. Claims about outcomes under alternative treatments would additionally require causal assumptions and supporting treatment-comparative evidence. The present contribution is a reproducible testing environment for that development; clinical individual-level utility remains unestablished.')
heading(m,'5. Conclusions')
p(m,'Synthetic cohorts of 476 can reproduce a declared aggregate PACIFIC reference while supporting distinct individual associations and death pathways. A response-age generator, constrained transports and an isocurve direct-death family make that nonuniqueness explicit. Cohort sampling and partial parameter uncertainty can be quantified separately under a fixed structure; structural alternatives remain scenarios without justified probability weights. The framework provides reproducible methodological testbeds, with clinical trajectory fidelity left unestablished.')
heading(m,'Abbreviations').paragraph_format.page_break_before=True
table(m,'Abbreviations used in the manuscript and supplement',['Abbreviation / name','Definition'],[('AI', 'Artificial intelligence'), ('CI', 'Confidence interval'), ('CR', 'Complete response'), ('CSV', 'Comma-separated values'), ('DOR', 'Duration of response'), ('GAMER', 'Generative Artificial intelligence tools in MEdical Research reporting guideline'), ('KM', 'Kaplan-Meier'), ('LLM', 'Large language model'), ('MC', 'Monte Carlo'), ('ORR', 'Objective response rate'), ('OS', 'Overall survival'), ('PACIFIC', 'Name of the phase III randomized trial of durvalumab after chemoradiotherapy'), ('PBIR', 'Probability of being in response'), ('PF', 'Progression-free'), ('PFS', 'Progression-free survival'), ('PR', 'Partial response'), ('RM', 'Restricted mean'), ('SD', 'Standard deviation'), ('pp', 'Percentage points')],[1.2,5.3])
abbreviation_note=p(m,'PACIFIC is a trial name, not an expanded acronym. Single-letter state symbols and Greek parameters are mathematical notation defined in Methods. KM denotes Kaplan-Meier when referring to survival curves; K_M(t) denotes a distinct model-specific cumulative exit clock in Supplementary Methods S3.')
abbreviation_note.alignment=WD_ALIGN_PARAGRAPH.LEFT
for run in abbreviation_note.runs:run.font.size=Pt(9)
heading(m,'Research transparency')
p(m,'Data and code: Only published aggregate summaries and generated records were used. No participant-level PACIFIC records were accessed. Aggregate inputs, executable generators, frozen outputs, configurations, tests and verification reports accompany this draft as Supplementary Code. The additional post-review sensitivities, source inputs, attempt logs and checks accompany the code as a separate reproducible module. No public repository accession or software DOI has yet been assigned.')
related(m)
p(m,'Funding: This research received no funding.')
p(m,'Ethics approval and consent to participate: Not required. This methodological study used only publicly available aggregate trial summaries and computer-generated synthetic records, involved no participant recruitment or intervention, and accessed no identifiable or participant-level data. No ethics committee approval or exemption was sought. Consent to participate was not applicable.')
p(m,'Artificial intelligence (AI) assistance: OpenAI Codex, based on GPT-6, supported code implementation, computational checking, literature-search assistance and English drafting and revision during 14-15 December 2026. The investigator confirmed use of the same model for the preceding phases. An exact API snapshot identifier was not recorded. Iterative instructions specified source documents, assumptions and checks; no model was trained or fine-tuned. Numerical histories were generated by the supplied algorithms and seeded pseudorandom generators, not by language-model sampling. Sources and numerical claims were checked against the supplied publications, frozen outputs, independent calculations and tests. The investigators directed the work and retain responsibility for the methods, interpretation and final text. Supplementary Methods S16 maps the disclosure to the Generative Artificial intelligence tools in MEdical Research (GAMER) guideline [17].')
first=[]
for paragraph in m.paragraphs:
 for group in re.findall(r'\[([1-9]\d*(?:,[1-9]\d*)*)\]',paragraph.text):
  for number in map(int,group.split(',')):
   if number not in first:first.append(number)
assert set(first)==set(range(1,len(REFS)+1))
CITE_MAP={old:i+1 for i,old in enumerate(first)}
remap_citations(m,CITE_MAP)
ORDERED_REFS=[REFS[i-1] for i in first]
(ROOT/'reports/REFERENCE_REGISTER.json').write_text(json.dumps(ORDERED_REFS,indent=2,ensure_ascii=False))
(ROOT/'reports/REFERENCE_NUMBER_MAP.json').write_text(json.dumps(CITE_MAP,indent=2))
bibliography(m,ORDERED_REFS)
figure(m,'figure_1_nonidentifiability.png','Figure 1. Matched marginal targets and different retrospective associations. A: lines connect analytical landmark values; circles are averages of 1,000 age-clock cohorts. The two transports preserve the same cohort marginal functions, not only the plotted landmarks. B: alive-at-60 fractions among virtual patients assigned documented response before the assumed month-24 limit. Boxes show medians and interquartile ranges; whiskers show 2.5th-97.5th percentiles across 1,000 paired cohorts, with outliers omitted. These are retrospective, selected-group associations and conditional transport extremes, not causal response effects, clinical estimates or confidence intervals.')
figure(m,'figure_2_uncertainty.png','Figure 2. Conditional uncertainty under the basal structure and primary partial-parameter family. A: predictive variance shares for a cohort of 476; structural uncertainty is not assigned a probability distribution. B: medians and 2.5th-97.5th percentiles for three different quantities: population mean under 3,000 parameter draws, cohort mean under 250 fixed-parameter replicates, and cohort mean under 4,000 nested replicates from 200 parameter draws. The three ranges are not interchangeable confidence intervals; DOR and onset form remain fixed in the parameter experiment.')
figure(m,'figure_3_structures.png','Figure 3. Selected structural sensitivities at point parameters. A: analytical restricted response times for assumed onset scenarios; this is a scenario comparison, not an uncertainty interval. B: an isocurve family changes the assumed share of deaths direct from PF while preserving the reference survival curves. The dotted line marks the point-reference feasibility cap within this particular family (rho=0.524658), not a universal or clinical bound. All plotted fractions are model expectations.')
save(m,'MANUSCRIPT_DRAFT_EN')

s=base(TITLE,'Supplementary methods and results')
p(s,'This supplement accompanies the separate methodological simulation manuscript. Reference numbers refer to the main manuscript. All numerical cohorts are synthetic. Calendar time is measured from randomization; response duration is measured from onset. Unless stated otherwise, restricted times are months per randomized patient within calendar months 0-60.')
heading(s,'S1. Evidence, denominators and input table')
p(s,'Published aggregate evidence [1,2] is distinguished from the structural assignments below. OS and PFS use 476 randomized patients; initial/mature response rates use 443 patients with measurable disease. Published response percentages are rounded; exact counts determine the documented-response subdistribution per randomized patient. DOR survival is conditional on response, with 132 mature responders. The initial/mature cuts are not observed onset landmarks, and nesting of individual responders across cuts is assumed.')
rows=[]
for row in read('published','published_survival.csv'):
 rows.append([row['endpoint'],row['time_months'],n(100*float(row['value']),1),n(100*float(row['lower95']),1)+'-'+n(100*float(row['upper95']),1),'Calibration' if row['role']=='derivation' else 'Extrapolation check'])
table(s,'Table S1. Published survival inputs [2]',['Endpoint','Month','Estimate, %','Pointwise 95% CI, %','Use'],rows,[1.0,.6,.95,1.6,2.35])
table(s,'Table S2. Published response inputs [1,2]',['Measure and origin','Value','Denominator and uncertainty'],[
 ['Initial ORR, analysis cut','126/443 (28.4%)','443; reported 95% CI 24.3-32.9%'],['Mature ORR, analysis cut','132/443 (29.8%)','443; reported 95% CI 25.6-34.3%'],['DOR survival at duration 12/24/36/48/60 months','81.1 / 70.0 / 58.7 / 53.0 / 51.1%','132 responders; joint DOR interval uncertainty not supplied'],['Initial CR/PR counts','6 / 120','443; no separate CR/PR clocks generated']],[2.5,1.7,2.3])
p(s,'DOR ends at progression or death without prior progression [11]. Administrative censoring is a separate observation rule. The mature ORR is 132/443=29.8% after rounding, as reported in Table A2 of the source publication [2]. The conditional measurable-stratum response time is 10.9143 months (=10.157591470 × 476/443), a different denominator-based estimand under the same assumed response mechanism, not a correction for unobserved biological response in the 33 remaining patients. No tumor measurements, individual assessment dates, event causes or actual joint trial histories were available. The final model retains a same-cohort extrapolation discrepancy: its 60-month PFS is 30.8991%, versus the published 33.1%. This discrepancy is not removed by synthesis.')
heading(s,'S2. Survival reference, propagation and integrals')
p(s,'The row probability vector begins at (1,0,0). On each calendar segment, the basal accounting generator is')
eq(s,[sub('Q','i'),' = ',matrix([['−λᵢ','λᵢ','0'],['0','−μᵢ','μᵢ'],['0','0','0']]),',   π(t+v)=π(t)exp(',sub('Q','i'),'v).'],'Q_i=[[-lambda_i,lambda_i,0],[0,-mu_i,mu_i],[0,0,0]]; pi(t+v)=pi(t)expm(Q_i v).')
p(s,'The PF exit rate is lambda_i=−log(PFS(b)/PFS(a))/(b−a). The effective P-to-D rate is solved nonnegatively to OS(b), conditional on the incoming state vector. For an incoming (x,y), PF(v)=x exp(−lambda v) and P(v)=y exp(−mu v)+lambda x[exp(−lambda v)−exp(−mu v)]/(mu−lambda). The equal-rate case uses its continuous limit. Propagation and areas were also checked using matrix exponentials with augmented integral blocks; no stochastic simulation is needed for these reference means.')
table(s,'Table S3. Calculated reference rates within the declared topology',['Calendar interval, months','PF exit / month','Effective P-to-D / month'],[[('0-12','12-24','24-60')[i],n(row['lambda'],9),n(row['mu'],9)] for i,row in enumerate(read('published','rates.csv'))],[2.5,2,2])
p(s,'On each 12-month response-duration interval, the DOR hazard equals minus the log of the endpoint survival ratio divided by 12, across duration knots 0,12,24,36,48,60. These interpolate published landmarks, rather than identify a unique within-interval hazard. DOR is evaluated only within the duration support required by the 60-month calendar analysis; auxiliary duration draws are distinguished from calendar-observed outcomes.')
table(s,'Table S4. Continuous reference occupancies integrated to 60 months',['Quantity','Months per randomized patient'],[[k,n(A['baseline',k],9)] for k in ['RM_R','RM_C','RM_P','RM_D']],[3.5,3])
p(s,'The continuous response integral is 10.157591470 months. The earlier 0.05-month trapezoidal implementation gives 10.160894153, a difference of 0.003302684 months. Continuous C is 18.449019437 versus 18.445721957 on that grid. These are known integration differences, not changed clinical inputs. The continuous primary partial range is 8.725612834-11.642143664; the earlier grid upper endpoint rounds to 11.65 rather than 11.64.')
heading(s,'S3. Response-age construction and continuous feasibility')
p(s,'Let a=126/476, b=132/476 and u_0=33/476. The basal onset density is a/10 on (2,12) and (b−a)/12 on (12,24). Conditional DOR survival S(v|u) and density e(v|u) determine response occupancy and its ending flow:')
eq(s,['R(t)=',integral('0','t',['S(t−u|u)d',sub('F','R'),'(u)']),',   ',sub('E','R'),'(t)=',integral('0','t',['e(t−u|u)d',sub('F','R'),'(u)'])],'R(t)=int S(t-u|u)dF_R(u); E_R(t)=int e(t-u|u)dF_R(u).')
p(s,'Set C=PF−R, G_C=lambda PF−E_R and gamma=G_C/C. For an eligibility multiplier xi, C_U=u_0 exp(−xi integral gamma) and C_M=C−C_U. Eligible response-entry hazard is alpha=f/C_M; the eligible control-to-first-PFS hazard is gamma_M=(G_C−xi gamma C_U)/C_M. These imply C_M prime=−f−gamma_M C_M, R prime=f−E_R and total PF prime=−lambda PF. The basal case xi=1 assigns a common control-exit hazard, without imposing equal whole-subgroup PFS. Already-responding patients use their response-duration hazard.')
p(s,'An eligible first-C-event clock uses K_M(t)=−log[C_M(t)/(443/476)]. Its inverse determines a control exit; the cause probabilities split entry to response and first PFS using their hazard shares. A response entry starts the duration clock. Calendar knots and onset atoms are handled explicitly. At an atom, response entry is a jump of eligible probability mass and must fit available C_M. Exactly 443 eligibility labels are shuffled per cohort, but realized response counts remain random.')
p(s,'Full-support audits bound C, G_C, C_M and required eligible hazards on intervals, including both sides of rate changes and atom jumps. Mesh refinement resolves conservative interval bounds; sampled point positivity alone does not certify a continuous model. In the 15,000-draw audit, 55 cases required refinement, all resolved. Nonnegative occupancy with negative G_C is insufficient for this no-return response mechanism. Stress onset at month 48 demonstrates that distinction.')
heading(s,'S4. Paired transports and interpretation of association')
p(s,'For each age-clock cohort, preserve every patient first-PFS event, onset, duration and administrative censoring. Process finite death times in order and assign each without replacement to a patient with first-PFS time no later than that death and no previous assigned death. A binary response-priority cost favors deaths among patients with response, or those without documented response. Random priorities break ties. Support and complete assignment are verified; all assigned deaths occur after the relevant first-PFS event. The alive-state multiset at each time therefore remains unchanged.')
p(s,'This is a constrained retrospective permutation. All PF, R, C, P and D occupancies and their restricted areas match the paired source cohort exactly. The comparison changes the association of response history with later death. Because actual onset, duration and censoring are retained, observed DOR Kaplan-Meier values are also identical within the paired cohort. Records in a transported cohort are dependent through the assignment. Its extrema concern the fixed support and binary objective, not all longitudinal laws compatible with the trial summaries.')
rows=[]
for mode,label in LABELS.items():
 x=DR[mode,'response_alive_fraction_60'];rows.append([label,n(100*float(x['mean'])),n(100*float(x['P2_5'])),n(100*float(x['P97_5']))])
table(s,'Table S5. Retrospective response-alive fractions across paired cohorts',['Mechanism','Mean, %','2.5th percentile, %','97.5th percentile, %'],rows,[2.8,1,1.35,1.35])
p(s,'Each value summarizes a within-cohort fraction, not the pooled ratio across all synthetic patients. Response groups use future response status and survival to onset; immortal-time and selection effects preclude causal interpretation. No observed PACIFIC subgroup survival is estimated.')
heading(s,'S5. Direct-death family and its conditional cap')
p(s,'The basal equations are PF_0 prime=−lambda_0 PF_0 and P_0 prime=lambda_0 PF_0−mu_0 P_0. Choose rho and let delta=rho mu_0 P_0/PF_0, PF-to-P rate=lambda_0−delta, and mu_rho=(1−rho)mu_0. Their substituted equations are PF prime=−lambda_0 PF and P prime=lambda_0 PF−rho mu_0 P_0−(1−rho)mu_0 P=lambda_0 PF−mu_0 P_0 at the reference. The same initial state therefore gives the same PF/P/OS trajectories.')
p(s,'Total death flow remains mu_0 P_0 and direct death flow is rho mu_0 P_0. At first PFS, the assumed direct-death routing probability is kappa=delta/lambda_0 for both response and control exits. Direct death ends DOR if response is active. The residual route enters P with calendar death rate mu_rho. Clinical event cause is generated from this assumption; it is not inferred from PACIFIC.')
eq(s,[sub('ρ','cap'),' = min(1, inf ',frac([sub('λ','0'),'(t)',sub('PF','0'),'(t)'],[sub('μ','0'),'(t)',sub('P','0'),'(t)']),')'],'rho_cap=min(1,inf_t lambda_0(t)PF_0(t)/(mu_0(t)P_0(t))) over P_0(t)>0.')
p(s,'The infimum uses t with P_0(t)>0. It is evaluated over intervals and one-sided knot values. The point-reference cap is 0.5246580115, active immediately after month 24. This is a feasibility restriction of this constructive family, not a population estimate or a universal bound on clinical deaths without progression. Its value depends on parameters; rho=0.50 is not feasible for every retained primary draw.')
heading(s,'S6. DOR-onset and eligibility sensitivities')
p(s,'Let w=126/132, S(v) the basal latent DOR curve and eta=+0.75 or −0.75. Early and late conditional curves are S_e=S+eta(1−w)S(1−S) and S_l=S−eta w S(1−S). The identity w S_e+(1−w)S_l=S holds at every duration. Conditional event density for S+cS(1−S) is hS(1+c−2cS), which is nonnegative for the chosen c. Thus both selected alternatives are proper conditional curves. They retain latent pooled DOR and onset masses but change their dependence and hence calendar R.')
p(s,'Conditional survival inversion uses stable loss L=−expm1(−E), z=2L/[1−c+sqrt((1−c)²+4cL)] and hazard −log1p(−z), with explicit limits at c=0 and the horizon. This avoids small-budget cancellation near duration zero. Tests cover forward/inverse consistency at tiny as well as ordinary hazards. This numerical protection does not repair negative clinical hazards or change a model to force feasibility.')
p(s,'Eligibility multipliers xi=0.5 and 2 vary unmeasurable-group control risk while solving the residual eligible risk to preserve the same whole-cohort PF. These are subgroup-allocation examples, not fitted subgroup effects. They preserve response occupancy by construction. The xi=20 stress case is rejected rather than clipped when the residual eligible hazard becomes negative. Figure S1 shows the selected conditional DOR and eligibility subgroup curves.')
heading(s,'S7. Partial parameter families and conditioning')
p(s,'For each of six calibration OS/PFS landmarks, logit(p*) is normal with center logit(p) and standard deviation [logit(U)−logit(L)]/(2×1.96), using Table S1 pointwise intervals. The six draws are independent by assumption. Nonmonotone survival, PFS above OS, inability to solve nonnegative rates, anchor disorder and declared response constraints reject source attempts. This is a partial input law, not a joint trial likelihood or a calibrated posterior. Each family retained 3,000 source draws; attempt-level logs and rejection reasons remain in Supplementary Code.')
table(s,'Table S6. Assumed response-rate input families among 443 measurable patients',['Family','Construction of initial a and mature b'],[
 ['nested_jeffreys (primary)','p ~ Dirichlet(126.5,6.5,311.5); a=p1, b=p1+p2'],['common_quantile','U ~ Uniform(0,1); a=Beta(126.5,317.5) quantile(U); b=Beta(132.5,311.5) quantile(U)'],['overlap_100','p ~ Dirichlet(100.5,26.5,32.5,285.5); a=p1+p2, b=p1+p3; overlap 100 is assumed'],['independent_ordered','Independent a ~ Beta(126.5,317.5), b ~ Beta(132.5,311.5); reject a>b'],['nested_marginal_only','Same Dirichlet as primary; source acceptance omits residual PFS-flow constraint']],[2.0,4.5])
p(s,'All response masses are scaled by 443/476. The overlap construction still requires b≥a to use the selected cumulative-onset representation; it does not reconstruct who lost response between analyses. Family differences involve category priors and feasibility selection as well as dependence. They should not be interpreted as a controlled comparison changing only correlation. DOR and the onset shape are fixed in the parameter audit.')
table(s,'Table S7. Continuous joint audit and additional direct-death compatibility',['Family','Source retained','Joint feasible','Joint + rho .25','Joint + rho .50'],[[r['family'],r['source_accepted'],r['joint_certified'],r['joint_and_rho_0.25'],r['joint_and_rho_0.5']] for r in AUDIT['families']],[2.1,1.05,1.05,1.15,1.15])
p(s,'Only the occupancy-only comparator has additional joint failures: 883 negative residual PFS-flow cases, with 2,117 certified. No unresolved interval-bound cases remain. Every count conditions on previously source-accepted draws and the stated family. The 15,000-draw matrix-exponential audit includes the 883 flow-incompatible draws: algebraic survival-matrix validity does not establish joint response-flow admissibility. Compatibility fractions are not clinical probabilities or empirical event frequencies.')
heading(s,'S8. Simulation design and scenario accounting')
table(s,'Table S8. Aims, generators, estimands and performance measures [9]',['Design component','Declared experiment'],[
 ['Aim','Verify implementation; exhibit nonunique joint histories; separate conditional variation sources'],['Data-generating mechanisms','Piecewise survival; response-age generator; paired retrospective transports; 14 structural configurations'],['Estimands','OS/PFS/response occupancies; restricted state time; retrospective response-alive association; conditional variance shares'],['Methods','Integrated-hazard inversion; constrained assignment; continuous quadrature; independent matrix exponential; nested replication'],['Performance','Support and time order; analytic-vs-simulated agreement with MC error; feasibility counts; predictive variation']],[1.7,4.8])
table(s,'Table S9. Experiment sizes',['Experiment','Large-N check','Replicate design'],[
 ['Survival engine','1,000,000 individuals','1,000 cohorts of 476'],['Response-age and transports','952,000 individuals for age-clock','1,000 paired cohorts; 2,000 transported cohorts'],['Structural sensitivities','476,000 per feasible structure','250 cohorts per feasible structure; 2,750 total'],['Partial-parameter audit','15,000 archived draws','5 families of 3,000; no patient generation needed'],['Nested primary uncertainty','200 selected parameter draws','20 independent cohorts per draw; 4,000 total'],['Post hoc DOR observation check','476,000 per scenario, 3 scenarios','Reuses frozen structural child streams; no refit']],[2.25,1.9,2.35])
labels={**dict(timing),'eligibility_half':'Eligibility xi=0.5','eligibility_double':'Eligibility xi=2','direct_death_25':'Direct-death rho=.25','direct_death_50':'Direct-death rho=.50'}
feas=read('phase4','structural_feasibility.csv')
table(s,'Table S10. All declared point-reference structures',['Scenario identifier','Feasibility','Response time, months'],[[r['scenario_id'],r['status'],n(A[r['scenario_id'],'RM_R'],4) if (r['scenario_id'],'RM_R') in A and r['status']=='certified' else 'Not simulated'] for r in feas],[3.1,1.4,2])
p(s,'The three additional extreme stress configurations are retained in the accounting; 11/14 is not a general success probability. Negative residual flow or required rates are not repaired. Conditional feasible examples are not exhaustive searches over clinical laws. Random streams are allocated by recorded master seeds and SeedSequence child streams; paired transports share source histories, while the nested inner replicates use separate streams. Exact seed values and child-stream construction are supplied in configuration/source files.')
heading(s,'S9. Conditional variance and predictive ranges')
p(s,'For cohort statistic Y, estimate patient variation by the mean within-parameter replicate sample variance. Estimate parameter variation from analytic E(Y|theta) across all 3,000 primary source draws, all of which passed the joint audit. Total variance is their sum. The nested 200-by-20 outcomes provide predictive percentiles, rather than estimates of the parameter-mean percentiles. The estimated Monte Carlo standard error of the response-time patient-variance component is 0.01926 months squared; it is not scientific parameter uncertainty.')
table(s,'Table S11. Conditional standard deviations and patient variance shares',['Outcome','Patient SD','Parameter SD','Combined SD','Patient share, %'],[[k,n(r['patient_SD'],4),n(r['parameter_SD'],4),n(r['predictive_SD'],4),n(r['patient_variance_percent'],1)] for k,r in V.items()],[1.5,1.2,1.2,1.2,1.4])
p(s,'RM outcomes use months; probability outcomes use fractions. F_24 is cumulative documented response. R_60 is active documented response occupancy. The patient response-time SD is 0.8811 months, parameter SD 0.7411 and combined SD 1.1514. Patient/parameter shares are 58.6/41.4%; OS shares are 18.1/81.9% and PFS shares 18.3/81.7%. These apply to the primary parameter family and basal structure only. Alternative structures have no assigned probabilities and are not an omitted random component of a claimed total clinical uncertainty distribution.')
table(s,'Table S12. Distinct conditional response-time ranges',['Quantity','Range, months','Meaning'],[
 ['Population mean under partial input law',n(F['nested_jeffreys']['P2_5'])+'-'+n(F['nested_jeffreys']['P97_5']),'3,000 empirical primary parameter draws; fixed DOR/onset'],['Realized cohort mean under nested experiment',n(V['RM_R']['nested_predictive_P2_5'])+'-'+n(V['RM_R']['nested_predictive_P97_5']),'4,000 virtual cohorts; 200 parameter draws by 20 cohorts'],['Cohort mean at fixed point parameters',n(np.quantile([float(r['RM_R']) for r in P4 if r['scenario_id']=='baseline'],.025))+'-'+n(np.quantile([float(r['RM_R']) for r in P4 if r['scenario_id']=='baseline'],.975)),'2.5th-97.5th percentiles across 250 cohorts; parameters fixed'],['Chosen point-parameter onset scenarios','9.50-10.95','Scenario envelope, not percentiles or a universal bound']],[2.45,1.65,2.4])
heading(s,'S10. Post hoc DOR observation-layer diagnostic')
p(s,'This diagnostic was added during manuscript integration to distinguish latent compatibility from observed-KM compatibility. It reused frozen configurations and child streams for the basal and two DOR-onset alternatives, regenerated 476,000 individuals each, and checked that latent DOR outputs matched the archived large-N results to 10⁻¹². No parameter was refitted and no previous phase output was changed. The actual PACIFIC censoring mechanism was not available.')
p(s,'Let v be response duration and U onset. Under calendar censoring at 60, a response remains observable at duration v only when U≤60−v. Early/late onset masses still observable are W_e(v)=a clip[(min(12,60−v)−2)/10,0,1] and W_l(v)=(b−a) clip[(min(24,60−v)−12)/12,0,1]. For conditional densities e_e,e_l and survivals S_e,S_l, the large-sample observed product-limit hazard is')
eq(s,[sub('h','obs'),'(v)=',frac([sub('W','e'),'(v)',sub('e','e'),'(v)+',sub('W','l'),'(v)',sub('e','l'),'(v)'],[sub('W','e'),'(v)',sub('S','e'),'(v)+',sub('W','l'),'(v)',sub('S','l'),'(v)'])],'h_obs(v)=(W_e e_e+W_l e_l)/(W_e S_e+W_l S_l).')
p(s,'Integrating h_obs gives the asymptotic pooled product-limit curve within observed support. Basal onset-invariant DOR gives h_obs=h_DOR. Under onset-dependent DOR, changing early/late observation weights after duration 36 can induce informative censoring for the pooled duration distribution even though the latent mixture is unchanged. This is a property of the constructed observation mechanism, not evidence that the actual trial estimator is biased. Duration 60 has no observed support: onset begins at month 2 and administrative follow-up ends at month 60. No duration-60 observed KM value is reported.')
obs=read('observation','DOR_observation_diagnostic.csv')
table(s,'Table S13. Latent and asymptotic observed DOR targets in the post hoc diagnostic',['Scenario','Duration, months','Latent survival, %','Observed KM limit, %','Difference, pp'],[[r['scenario_id'],r['duration_months'],n(100*float(r['latent_target']),4),n(100*float(r['product_limit_asymptotic']),4),n(100*float(r['asymptotic_minus_latent']),4)] for r in obs if int(r['duration_months']) in [36,48,54]],[2.15,.85,1.15,1.2,1.15])
p(s,'Duration 54 is an interpolated reference value, not a published landmark. At 48 the offsets are +0.0493 and −0.0503 percentage points; at 54 they are +0.0652 and −0.0667. The diagnostic CSV also supplies empirical latent and observed estimates, which have finite-sampling error. These small selected-scenario offsets do not establish observational equivalence. The death transports in S4 retain onset and duration, so they preserve the exact observed DOR curve of their paired source cohort.')
heading(s,'S11. Verification, software and reproducibility')
table(s,'Table S14. Verification evidence, distinct from clinical validation',['Check','Result'],[
 ['Large-N and replicate means','All declared feasible experiments passed documented Monte Carlo checks; phase 4 has 506 large-N checks'],['Independent matrix calculations','15,000 parameter draws; maximum calibration error 2.175e-13; maximum integral discrepancy 1.254e-11 months'],['Exported history/summary audit','5,712 phase-4 example records and 6,750 cohort summary rows independently audited'],['Automated regression checks','Phase 2: 11 tests; phase 3: 11 tests; phase 4: 15 tests, including tiny-budget conditional DOR inversion'],['Observation-layer check','Frozen latent outputs reproduced; observed support and asymptotic pooled KM analyzed separately'],['Unavailable validation','No access to participant-level PACIFIC histories; no individual predictive or external joint-history validation']],[2.25,4.25])
p(s,'The scientific runtime is Python 3.12.16; phase packages supply frozen NumPy/SciPy/pandas/Matplotlib requirements, configurations, seeds, source and verification commands. No LLM is used to sample numerical patient histories. Supplementary Code separates the aggregate reference, survival-only generator, joint generator, uncertainty extension and post hoc observation diagnostic. Each package includes precomputed outputs and instructions for independent reproduction. Rerunning in an extracted working copy regenerates that copy only; the original releases remain frozen.')
p(s,'The archive contains aggregate and synthetic data only. Null clinical-event fields distinguish unobserved, beyond-horizon or nonapplicable values according to the package dictionaries. Administrative censoring does not become progression or response loss. No synthetic cohort is treated as additional independent clinical evidence or used to increase trial precision. Numerical agreement establishes implementation consistency under assumptions, not truth of the joint clinical mechanism.')
figure(s,'figure_S1_dependence.png','Figure S1. Selected dependence and subgroup assumptions. A: early/late conditional DOR curves under eta=+0.75 or −0.75; their weighted latent mixture equals the fixed reference at every duration. This does not imply equality of pooled observed Kaplan-Meier curves under calendar censoring (S10). B: eligibility-specific PFS under assumed xi=0.5, 1 or 2, with whole-cohort PFS preserved. Eligibility labels refer to documented-response eligibility, not measured biological response potential. All curves are model expectations, not observed subgroup estimates.')

for paragraph in s.paragraphs:
 if paragraph._p.xpath('.//w:drawing'):paragraph.paragraph_format.page_break_before=False

heading(s,'S12. Post-review five-landmark reconstruction').paragraph_format.page_break_before=True
p(s,'This deterministic sensitivity was added after review and fitted OS/PFS at 12, 24, 36, 48 and 60 months with five rate pairs. It retained the same onset and DOR mechanism. Months 48 and 60 are fitting targets only in this sensitivity; their baseline reserved-check role is unchanged. No extrapolation rule was selected using the reserved points. Maximum fitted-landmark error was below 1e-10 percentage points, and continuous response-flow feasibility was certified. This is reconstruction rather than independent validation.')
table(s,'Table S15. Separate five-point reconstruction and frozen basal reference',['Quantity','Basal reference','Five-point reconstruction'],[
 ['RM response, months',n(A['baseline','RM_R'],6),n(FIVE['RM_R'],6)],['RM control without response, months',n(A['baseline','RM_C'],6),n(FIVE['RM_C'],6)],['RM alive after PFS, months',n(A['baseline','RM_P'],6),n(FIVE['RM_P'],6)],['RM time after death, months',n(A['baseline','RM_D'],6),n(FIVE['RM_D'],6)],['Direct-death rho cap',n(.5246580115,6),n(FIVE['feasibility']['rho_cap'],6)]],[2.9,1.8,1.8])
p(s,'The lower rho cap (0.235086) makes rho=0.25 and rho=0.50 incompatible with this five-point family, although they were feasible at basal point parameters. The unchanged response time follows from unchanged response inputs and does not establish broad structural robustness. The published PFS pointwise interval at month 60 includes the basal prediction, but this does not remove its point discrepancy or establish overall fit. Rates and all fitted residuals are supplied in the revision module.')
heading(s,'S13. Analytic response moments and predictive-quantile precision')
p(s,'For individual restricted response time Y, E(Y²|theta)=integral dF_R(u) times 2 integral from 0 to 60-u of v S_DOR(v) dv. Since exactly 443 of 476 labels permit represented response and 33 have zero response time, Var(cohort mean|theta)=[E(Y²|theta)-E(Y|theta)²/(443/476)]/476. This conditions on independent histories within the fixed strata and the basal generator; it does not apply to arbitrary transported or dependent records. The second moment was independently checked by numerical quadrature.')
p(s,f'Across all 3,000 primary draws, the mean analytic patient variance was {n(AV["analytic_patient_variance"],6)} months²; across the selected 200 it was {n(AV["analytic_patient_variance_selected"],6)}. The recorded replicate estimate was 0.776422 months² with Monte Carlo standard error 0.019262, consistent with the selected analytic target. Using the full analytic patient component and parameter variance 0.549266 gives a 58.2% patient share, compared with 58.6% from the original mixed-size estimator. We retain the original table and figure and report this precision check separately.')
p(s,'The 200 draws were a simple random sample without replacement, not a selected or optimized subset. Their analytic means averaged 10.273537 months, versus 10.176746 over the 3,000-draw finite family. The selection standard error for that mean difference was 0.050637 months, with finite-population correction. A difference in these averages, or between mixture medians, does not by itself establish selection bias. The mixed-size estimator estimates the average conditional variance using 200 draws and the variance of conditional means using all 3,000; these target components need not use the same sample size.')
p(s,'For predictive-quantile precision, we used 3,000 bootstrap replicates that resampled 200 whole outer clusters with replacement, keeping the 20 inner cohorts within each sampled cluster. No second inner resampling was applied. This respects parameter-induced clustering; 4,000 outcomes are not treated as 4,000 independent parameter draws. The procedure approximates numerical Monte Carlo precision and omits the finite-population correction for outer selection. Its bootstrap spread is not a clinical confidence interval and does not address unmodeled covariance or DOR uncertainty.')
table(s,'Table S16. Predictive-quantile Monte Carlo precision',['Outcome','Lower endpoint','MC SE, lower','Upper endpoint','MC SE, upper'],[[key,*[n(float(next(r for r in QMC if r['metric']==key and float(r['probability'])==prob)[col]),4) for prob in [.025,.975] for col in ['estimate','cluster_bootstrap_MC_SE']]] for key in ['RM_R','RM_C','RM_P','RM_D','OS_60','PFS_60','R_60','F_24']],[1.2,1.35,1.3,1.35,1.3])
p(s,'RM outcomes and their standard errors use months; probability outcomes use fractions. The half-run bootstrap estimates are supplied to show numerical stability. The endpoint estimates remain those of the original nested experiment; resampling does not remove its finite-outer-sample variation.')
heading(s,'S14. Assumed landmark correlation sensitivity')
p(s,'The design was frozen before running this post-review sensitivity. We used the same six pointwise logit-normal input margins at months 12, 24 and 36, with Gaussian correlation equal to the Kronecker product of a 2-by-2 endpoint correlation matrix and a 3-by-3 temporal equicorrelation matrix. Temporal correlations were 0, 0.5 and 0.9; endpoint correlations were 0 or 0.5 in the five declared combinations. This is an assumed latent-normal correlation, not an estimated trial covariance or a correlation on the probability scale. Initial/additional/never-response probabilities followed the primary Dirichlet law independently before rejection. DOR and onset form remained fixed.')
p(s,'Each scenario retained the first 3,000 draws passing monotonicity, PFS≤OS, nonnegative-rate calibration and continuous joint response-flow certification. Inputs were not repaired. Attempt logs, pre- and post-acceptance empirical correlations, all retained rates and analytic estimands are supplied. Rejection conditions all retained distributions and can induce correlations beyond those specified before acceptance. The independent scenario is a fresh simulation, so it need not reproduce the archived primary quantiles exactly. No 48- or 60-month outcome was used to sample or choose the correlation rules.')
cs=[r for r in COR if r['metric']=='RM_R']
table(s,'Table S17. Correlation sensitivity of partial population-mean ranges',['Temporal / endpoint correlation','Accepted / attempts','RM response, months','OS60, %','PFS60, %'],[[n(r['temporal_correlation'],1)+' / '+n(r['endpoint_correlation'],1),r['accepted']+' / '+r['attempts'],n(r['P2_5'])+'-'+n(r['P97_5']),*['-'.join(n(100*float(q[k])) for k in ['P2_5','P97_5']) for metric in ['OS_60','PFS_60'] for q in COR if q['scenario']==r['scenario'] and q['metric']==metric]] for r in cs],[1.4,1.25,1.35,1.25,1.25])
p(s,'Increasing temporal correlation reduced the dispersion of the last PF-exit rate and the OS60 range in these scenarios. Response-time ranges changed less, while some restricted-time variances increased; therefore independence cannot be described as uniformly conservative. The direction and size of each effect depend on the input law and feasibility conditioning. These ranges remain conditional sensitivity summaries rather than calibrated posterior or confidence intervals.')
heading(s,'S15. Month-12 landmark association')
p(s,'Before generating these results, month 12 was selected because it is the first calibration endpoint and the end of the initial assumed onset interval. The population comprised virtual patients alive and PF at month 12. Response status used only onset at or before month 12; remaining patients were classified as without known response at that time, even if they responded later. The endpoint was survival to calendar month 60, conditional on this landmark population [16]. The 1,000 frozen phase-3 child streams were regenerated and original metrics reproduced to less than 1e-12. The landmark population and response labels were identical across paired constructions.')
table(s,'Table S18. Conditional survival to month 60 in the month-12 landmark population',['Construction','Known response at 12, %','No known response at 12, %'],[[LABELS[mode],*[n(100*float(next(r for r in LM if r['mechanism']==mode and r['response_known_by_landmark']==status)['mean_fraction'])) for status in ['True','False']]] for mode in LABELS],[2.8,1.85,1.85])
p(s,'Each percentage averages 1,000 within-cohort proportions; there were no empty groups. Mean group sizes were 115.350 with known response and 150.024 without known response. These differ from the original future-defined responder analysis and are not estimates of clinical PACIFIC subgroup survival. The death transports still use complete histories retrospectively; landmark classification does not make them prospective individual prediction models or establish a causal response effect. Per-cohort results, group sizes, percentile ranges and Monte Carlo standard errors accompany the revision module.')
heading(s,'S16. GAMER disclosure and research declarations').paragraph_format.page_break_before=True
p(s,'Funding: This research received no funding. Ethics approval and consent to participate were not required because the study used only public aggregate results and generated synthetic records, with no recruitment, intervention or access to identifiable or participant-level data. No ethics committee approval or exemption was sought. Consent to participate was not applicable.')
table(s,'Table S19. Disclosure mapped to GAMER [17]',['Reporting element','Study disclosure'],[
 ['General declaration','Generative AI assisted coding, computational checking, literature searches and English drafting/revision.'],['Tool specifications','OpenAI Codex, based on GPT-6; used during 14-15 December 2026. Investigator confirmed the same model for preceding phases. Exact API snapshot identifier was not recorded.'],['Prompting','Iterative source-grounded instructions supplied documents, scope, assumptions and checks. A task summary is supplied; a complete machine transcript and all intermediate prompts were not archived in the scientific package.'],['Role in the study','Coding and editorial assistance, not numerical generation of patient histories by an LLM. Seeded algorithms generated records.'],['New or fine-tuned model','None developed or fine-tuned.'],['Assisted sections','Methods, results, discussion, supplement, executable code and verification documentation.'],['Content verification','Source checks, independent matrix/quadrature calculations, frozen-result comparisons and automated tests; investigators retain responsibility and final author approval is required before submission.'],['Data privacy','Only published aggregate material and synthetic outputs; no participant-level clinical records used.'],['Impact on conclusions','Assistance informed code and wording. Scientific conclusions are supported by explicit algorithms and reported outputs, including infeasible scenarios and sensitivity to assumptions.']],[1.7,4.8])
p(s,'The disclosure follows the reporting topics in GAMER [17]; it does not imply that missing historical snapshot metadata or a complete prompt archive have been recovered. Neither funding absence nor ethics nonapplicability is an assertion that an ethics committee issued an exemption. Conflicts of interest, affiliations and individual author contributions remain for author confirmation.')
remap_citations(s,CITE_MAP)
save(s,'SUPPLEMENT_DRAFT_EN')
```
