## Supplementary material for "Synthetic Longitudinal Cohorts From Aggregate PACIFIC Data: Nonidentifiability and Conditional Uncertainty": COMPLETE_CODE: check_observation.py

```
"""Post hoc observation-layer diagnostic; no parameter refitting or prior-file edits."""
from pathlib import Path
import argparse,csv,json,sys
import numpy as np
from scipy.integrate import quad

def km(times,events,queries):
 event,count=np.unique(times[events],return_counts=True);ordered=np.sort(times)
 risk=len(times)-np.searchsorted(ordered,event,side='left');prod=np.cumprod(1-count/risk)
 result={}
 for t in queries:
  if t>times.max():result[t]=None;continue
  i=np.searchsorted(event,t,side='right')-1;result[t]=float(prod[i]) if i>=0 else 1.
 return result

def limit_at(model,duration):
 if duration>=58:return None
 def hazard(v):
  we=model.a*np.clip((min(12,60-v)-2)/10,0,1)
  wl=(model.b-model.a)*np.clip((min(24,60-v)-12)/12,0,1)
  denominator=we*model.conditional_S(v,model.early_c)+wl*model.conditional_S(v,model.late_c)
  numerator=we*model.conditional_exit(v,model.early_c)+wl*model.conditional_exit(v,model.late_c)
  return float(numerator/denominator)
 nodes=sorted({0.,float(duration),*[v for v in [12,24,36,48] if 0<v<duration]})
 return float(np.exp(-sum(quad(hazard,a,b,epsabs=2e-12)[0] for a,b in zip(nodes,nodes[1:]))))

def main():
 parser=argparse.ArgumentParser();parser.add_argument('--phase4-root',required=True,type=Path);parser.add_argument('--output',required=True,type=Path);args=parser.parse_args()
 root=args.phase4_root.resolve();sys.path.insert(0,str(root/'src'));args.output.mkdir(parents=True,exist_ok=True)
 from scenario_model import ScenarioModel
 import survival_engine as survival
 import joint_scenarios as joint
 cfg=json.loads((root/'configs/phase4.json').read_text());scenarios=json.loads((root/'configs/scenarios.json').read_text())
 with (root/'outputs/phase4/structural_large_N_checks.csv').open() as f:frozen={(r['scenario_id'],r['metric']):r for r in csv.DictReader(f)}
 seeds=np.random.SeedSequence([cfg['master_seed'],1]).spawn(len(scenarios));rows=[]
 queries=[12,24,36,48,54,60]
 for sc,seed in zip(scenarios,seeds):
  if sc['id'] not in ['baseline','late_DOR_shorter','late_DOR_longer']:continue
  model=ScenarioModel(survival.load_rates(root/'data/rates.csv'),root/'data/response_landmarks.csv',cfg,sc)
  clocks=model.clocks(cfg['inverse_grid_step']);large_seed,_=seed.spawn(2)
  paths=joint.simulate(cfg['structural_convergence_n'],np.random.default_rng(large_seed),model,clocks)
  r=paths['response'];onset=paths['onset'][r];duration=paths['duration'][r]
  observed=np.minimum(duration,60-onset);event=duration<=60-onset;estimates=km(observed,event,queries)
  for v in queries:
   latent=float((duration>v).mean());limit=limit_at(model,v)
   if v in cfg['landmarks']:assert abs(latent-float(frozen[sc['id'],f'DOR_S_{v}']['simulated']))<1e-12
   target=float(model.S(v))
   rows.append(dict(scenario_id=sc['id'],duration_months=v,latent_target=target,latent_empirical=latent,
                    product_limit_asymptotic=limit,product_limit_empirical=estimates[v],
                    asymptotic_minus_latent=None if limit is None else limit-target,
                    observation_status='within_observed_support' if estimates[v] is not None else 'not_estimable',
                    published_landmark=v in cfg['landmarks'],post_hoc_diagnostic=True))
 with (args.output/'DOR_observation_diagnostic.csv').open('w',newline='') as f:
  w=csv.DictWriter(f,fieldnames=list(rows[0]));w.writeheader();w.writerows(rows)
 # Exact invariance of the latent mixture and zero offset in the baseline.
 for row in rows:
  if row['scenario_id']=='baseline' and row['product_limit_asymptotic'] is not None:
   assert abs(row['asymptotic_minus_latent'])<1e-10
 report=dict(status='pass',post_hoc=True,seed_and_settings_reused_from_frozen_phase4=True,parameters_refitted=False,
             trajectories_per_scenario=cfg['structural_convergence_n'],scenarios=3,
             latent_DOR_values_match_frozen_large_N_outputs=True,
             unsupported_duration_60_not_reported_as_KM=True,
             max_absolute_asymptotic_offset_below_58=max(abs(r['asymptotic_minus_latent']) for r in rows if r['asymptotic_minus_latent'] is not None),
             implication='Latent marginal matching is not full observational equivalence under onset-dependent duration and calendar censoring')
 (args.output/'verification.json').write_text(json.dumps(report,indent=2));print(json.dumps(report,indent=2))

if __name__=='__main__':main()
```
