## Supplementary material for "Synthetic Longitudinal Cohorts From Aggregate PACIFIC Data: Nonidentifiability and Conditional Uncertainty": COMPLETE_CODE: doc_helpers.py

```
"""Project-style DOCX authoring with native OMML mathematics."""
from pathlib import Path
from copy import deepcopy
import re
from docx import Document
from docx.shared import Inches,Pt,RGBColor
from docx.enum.text import WD_ALIGN_PARAGRAPH
from docx.oxml import OxmlElement
from docx.oxml.ns import qn
from docx.opc.constants import RELATIONSHIP_TYPE as RT
ROOT=Path(__file__).resolve().parents[1]
TEXT=[]

def base(title,kind):
 d=Document(ROOT/'templates/reference_manuscript.docx')
 for child in list(d._element.body):
  if child.tag!=qn('w:sectPr'):d._element.body.remove(child)
 for rel in list(d.part.rels.values()):
  if rel.reltype in [RT.IMAGE,RT.HYPERLINK]:d.part.drop_rel(rel.rId)
 for s in d.sections:
  for header in [s.header,s.first_page_header,s.even_page_header]:
   for p in header.paragraphs:
    if p.runs:
     p.runs[0].text='Synthetic longitudinal PACIFIC cohorts'
     for run in p.runs[1:]:run.text=''
 d.core_properties.title=title;d.core_properties.author='MARKOV-PACIFIC project; draft for author review'
 d.core_properties.subject='Methodological simulation study from aggregate trial summaries'
 setting=d.settings.element.find(qn('w:updateFields'))
 if setting is None:setting=OxmlElement('w:updateFields');d.settings.element.append(setting)
 setting.set(qn('w:val'),'true')
 p=d.add_paragraph(title,'Title');p.alignment=WD_ALIGN_PARAGRAPH.CENTER
 p.paragraph_format.space_before=Pt(55);p.paragraph_format.space_after=Pt(25)
 for t in [kind,'Scientific draft for author review','15 December 2026']:
  p=d.add_paragraph(t);p.alignment=WD_ALIGN_PARAGRAPH.CENTER
  if t==kind:
   for run in p.runs:run.italic=True
 d.add_page_break();TEXT.append(title+'\n\n'+kind)
 return d

def scientific_runs(q,text):
 greek={'lambda':'λ','gamma':'γ','alpha':'α','delta':'δ','kappa':'κ','theta':'θ','rho':'ρ','eta':'η','xi':'ξ','mu':'μ'}
 text=re.sub(r'(?<![A-Za-z])('+ '|'.join(greek)+r')(?![A-Za-z])',lambda m:greek[m.group()],text)
 pattern=r'((?:PF|P|C|G|E|F|K|S|W|h|e|u|λ|μ|γ|δ))_([A-Za-z0-9ρ]+)'
 pos=0
 for match in re.finditer(pattern,text):
  q.add_run(text[pos:match.start()]);q.add_run(match.group(1));q.add_run(match.group(2)).font.subscript=True;pos=match.end()
 q.add_run(text[pos:])

def p(d,text,style='Normal'):
 q=d.add_paragraph(style=style)
 prefix=next((x for x in ['Background:','Methods:','Results:','Conclusions:'] if text.startswith(x)),None)
 if prefix:q.add_run(prefix).bold=True;scientific_runs(q,text[len(prefix):])
 else:scientific_runs(q,text)
 if style=='Normal':q.alignment=WD_ALIGN_PARAGRAPH.JUSTIFY
 q.paragraph_format.widow_control=True
 TEXT.append(text);return q

def heading(d,text,level=1):return p(d,text,f'Heading {level}')

def hyperlink(paragraph,label,url):
 element=OxmlElement('w:hyperlink');element.set(qn('r:id'),paragraph.part.relate_to(url,RT.HYPERLINK,is_external=True))
 run=OxmlElement('w:r');rp=OxmlElement('w:rPr');color=OxmlElement('w:color');color.set(qn('w:val'),'2E74B5');rp.append(color);run.append(rp)
 text=OxmlElement('w:t');text.text=label;run.append(text);element.append(run);paragraph._p.append(element)

def related(d):
 text='Related prior work: An earlier preprint by the project authors addressed aggregate response and survival state occupancy ('
 q=p(d,text);hyperlink(q,'doi:10.1101/2025.10.01.25337053','https://doi.org/10.1101/2025.10.01.25337053');q.add_run('). The present study develops synthetic longitudinal generators, constructive nonidentifiability examples and conditional uncertainty analyses from the same public trial summaries. The reference model is restated in full here.')
 TEXT[-1]=q.text

def table(d,title,headers,rows,widths=None):
 cap=p(d,title,'Caption');cap.paragraph_format.keep_with_next=True
 t=d.add_table(rows=1,cols=len(headers));t.autofit=False;widths=widths or [6.5/len(headers)]*len(headers)
 for col,w in zip(t.columns,widths):col.width=Inches(w)
 for node,w in zip(t._tbl.tblGrid.gridCol_lst,widths):node.set(qn('w:w'),str(round(w*1440)))
 tw=t._tbl.tblPr.find(qn('w:tblW'));tw.set(qn('w:type'),'dxa');tw.set(qn('w:w'),'9360')
 for j,value in enumerate(headers):t.rows[0].cells[j].text=str(value)
 repeat=OxmlElement('w:tblHeader');t.rows[0]._tr.get_or_add_trPr().append(repeat)
 for row in rows:
  cells=t.add_row().cells
  for j,value in enumerate(row):cells[j].text=str(value)
 for i,row in enumerate(t.rows):
  row._tr.get_or_add_trPr().append(OxmlElement('w:cantSplit'))
  for j,cell in enumerate(row.cells):
   cell.width=Inches(widths[j]);tcpr=cell._tc.get_or_add_tcPr()
   shade=OxmlElement('w:shd');shade.set(qn('w:fill'),'2E74B5' if i==0 else ('F4F6F8' if i%2==0 else 'FFFFFF'));tcpr.append(shade)
   borders=OxmlElement('w:tcBorders')
   for edge in ['top','left','bottom','right']:
    e=OxmlElement('w:'+edge);e.set(qn('w:val'),'single');e.set(qn('w:sz'),'4');e.set(qn('w:color'),'D9D9D9');borders.append(e)
   tcpr.append(borders)
   for q in cell.paragraphs:
    q.alignment=WD_ALIGN_PARAGRAPH.LEFT;q.paragraph_format.space_before=Pt(3);q.paragraph_format.space_after=Pt(3)
    q.paragraph_format.keep_with_next=(i==0)
    for run in q.runs:
     run.font.name='Calibri';run.font.size=Pt(9)
     if i==0:run.bold=True;run.font.color.rgb=RGBColor(255,255,255)
 TEXT.append(title+'\n'+' | '.join(headers)+'\n'+'\n'.join(' | '.join(map(str,row)) for row in rows))
 return t

def figure(d,file,caption):
 q=d.add_paragraph();q.paragraph_format.page_break_before=True;q.add_run().add_picture(str(ROOT/'figures'/file),width=Inches(6.5));q.paragraph_format.keep_with_next=True
 p(d,caption,'Caption')

# Native mathematical objects. Strings become math runs; compound notation
# uses true OMML subscripts, fractions, integrals and matrices.
def r(text):
 e=OxmlElement('m:r');t=OxmlElement('m:t');t.set(qn('xml:space'),'preserve');t.text=str(text);e.append(t);return e

def append(parent,items):
 if isinstance(items,(str,int,float)):items=[items]
 for item in items:parent.append(r(item) if isinstance(item,(str,int,float)) else deepcopy(item))
 return parent

def sub(base,index):
 x=OxmlElement('m:sSub')
 e=OxmlElement('m:e');append(e,base);ss=OxmlElement('m:sub');append(ss,index);x.extend([e,ss]);return x

def frac(num,den):
 x=OxmlElement('m:f');n=OxmlElement('m:num');append(n,num);de=OxmlElement('m:den');append(de,den);x.extend([n,de]);return x

def integral(lo,hi,body):
 x=OxmlElement('m:nary');pr=OxmlElement('m:naryPr')
 for tag,value in [('chr','∫'),('limLoc','subSup'),('grow','1')]:
  child=OxmlElement('m:'+tag);child.set(qn('m:val'),value);pr.append(child)
 ss=OxmlElement('m:sub');append(ss,lo);sp=OxmlElement('m:sup');append(sp,hi);e=OxmlElement('m:e');append(e,body)
 x.extend([pr,ss,sp,e]);return x

def matrix(rows):
 delim=OxmlElement('m:d');pr=OxmlElement('m:dPr')
 for tag,ch in [('begChr','['),('endChr',']')]:
  a=OxmlElement('m:'+tag);a.set(qn('m:val'),ch);pr.append(a)
 e=OxmlElement('m:e');mat=OxmlElement('m:m')
 for row in rows:
  mr=OxmlElement('m:mr')
  for item in row:cell=OxmlElement('m:e');append(cell,item);mr.append(cell)
  mat.append(mr)
 e.append(mat);delim.extend([pr,e]);return delim

def eq(d,items,plain):
 q=d.add_paragraph();q.alignment=WD_ALIGN_PARAGRAPH.CENTER
 q.paragraph_format.space_before=Pt(5);q.paragraph_format.space_after=Pt(7)
 para=OxmlElement('m:oMathPara');pr=OxmlElement('m:oMathParaPr');jc=OxmlElement('m:jc');jc.set(qn('m:val'),'center');pr.append(jc);para.append(pr)
 math=OxmlElement('m:oMath');append(math,items);para.append(math);q._p.append(para);TEXT.append(plain);return q

def bibliography(d,refs):
 heading(d,'References')
 for i,ref in enumerate(refs,1):
  q=p(d,f'{i}. {ref["text"]}')
  if ref.get('url'):q.add_run(' ');hyperlink(q,ref['url'],ref['url'])
  q.alignment=WD_ALIGN_PARAGRAPH.LEFT
  for run in q._p.xpath('.//w:r'):
   rp=run.find(qn('w:rPr'))
   if rp is None:rp=OxmlElement('w:rPr');run.insert(0,rp)
   sz=OxmlElement('w:sz');sz.set(qn('w:val'),'18');rp.append(sz)
  q.paragraph_format.space_after=Pt(3)

def save(d,name):
 d.save(ROOT/f'documents/{name}.docx');(ROOT/f'documents/{name}.md').write_text('\n\n'.join(TEXT)+'\n');TEXT.clear()
```
