## Supplementary material for "Synthetic Longitudinal Cohorts From Aggregate PACIFIC Data: Nonidentifiability and Conditional Uncertainty": COMPLETE_CODE: make_figures.py

```
"""English publication figures from frozen simulation outputs; no model refitting."""
from pathlib import Path
import csv,json,os
import numpy as np
ROOT=Path(__file__).resolve().parents[1]
os.environ.setdefault('MPLCONFIGDIR',str(ROOT/'.cache/matplotlib'))
os.environ.setdefault('XDG_CACHE_HOME',str(ROOT/'.cache'))
import matplotlib
matplotlib.use('Agg')
import matplotlib.pyplot as plt
plt.rcParams.update({'font.size':12,'axes.titlesize':13,'legend.fontsize':9,'axes.spines.top':False,'axes.spines.right':False})
def read(phase,name):return list(csv.DictReader((ROOT/f'data/{phase}/{name}').open()))
def save(fig,name):
 fig.tight_layout()
 for ext in ['png','svg','pdf']:fig.savefig(ROOT/f'figures/{name}.{ext}',dpi=240,bbox_inches='tight')
 plt.close(fig)

def main():
 p3=read('phase3','cohort_metrics.csv');v3=json.loads((ROOT/'data/phase3/verification.json').read_text());truth=v3['analytical_reference'];times=[12,24,36,48,60]
 fig,ax=plt.subplots(1,2,figsize=(10,4.2))
 base=[r for r in p3 if r['mechanism']=='age_clock']
 for prefix,label,color in [('R','Active documented response','#087f8c'),('PFS','PFS','#668d3c'),('OS','OS','#555555')]:
  target=[truth[f'{prefix}_{t}'] for t in times]
  ax[0].plot(times,target,'-',color=color,label=label)
  ax[0].plot(times,[np.mean([float(r[f'{prefix}_{t}']) for r in base]) for t in times],'o',color=color,ms=4)
 ax[0].set(xlabel='Months from randomization',ylabel='Marginal probability',ylim=(0,1),xticks=times,title='A. Reference values and cohort means')
 ax[0].legend(loc='upper right',fontsize=8)
 modes=['age_clock','transport_response_first','transport_nonresponse_first']
 values=[[float(r['response_alive_fraction_60']) for r in p3 if r['mechanism']==m] for m in modes]
 ax[1].boxplot(values,whis=(2.5,97.5),showfliers=False,widths=.5,patch_artist=True,boxprops={'facecolor':'#dcecef'})
 ax[1].set(xticks=[1,2,3],xticklabels=['Age-clock\ngenerator','Response-first\ntransport','No-response-first\ntransport'],ylim=(0,1),ylabel='Fraction alive at 60 among virtual responders',title='B. Different retrospective associations')
 save(fig,'figure_1_nonidentifiability')
 p4=read('phase4','structural_cohort_metrics.csv');nested=read('phase4','nested_cohort_metrics.csv')
 var={r['metric']:r for r in read('phase4','variance_decomposition.csv')}
 fs=next(r for r in read('phase4','parameter_family_summaries.csv') if r['family']=='nested_jeffreys' and r['conditioning']=='joint_certified' and r['metric']=='RM_R')
 fig,ax=plt.subplots(1,2,figsize=(10.5,4.3),gridspec_kw={'width_ratios':[1,1.3]})
 keys=['RM_R','OS_60','PFS_60'];a=np.array([float(var[k]['patient_variance_percent']) for k in keys]);b=100-a
 ax[0].barh(range(3),a,color='#087f8c',label='Finite-cohort sampling')
 ax[0].barh(range(3),b,left=a,color='#d88b35',label='Partial parameter distribution')
 for i,(u,v) in enumerate(zip(a,b)):
  ax[0].text(u/2,i,f'{u:.0f}%',ha='center',va='center',color='white',fontsize=10)
  ax[0].text(u+v/2,i,f'{v:.0f}%',ha='center',va='center',fontsize=10)
 ax[0].set(yticks=range(3),yticklabels=['Response time','60-month OS','60-month PFS'],xlim=(0,100),xlabel='Predictive variance (%)',title='A. Basal structure, primary family')
 ax[0].invert_yaxis();ax[0].legend(loc='upper center',bbox_to_anchor=(.5,-.16),fontsize=8)
 fixed=np.array([float(r['RM_R']) for r in p4 if r['scenario_id']=='baseline']);mix=np.array([float(r['RM_R']) for r in nested])
 estimates=[(float(fs['median']),float(fs['P2_5']),float(fs['P97_5'])),
            (np.median(fixed),np.quantile(fixed,.025),np.quantile(fixed,.975)),
            (np.median(mix),np.quantile(mix,.025),np.quantile(mix,.975))]
 for i,(m,lo,hi) in enumerate(estimates):ax[1].errorbar(m,i,xerr=[[m-lo],[hi-m]],fmt='o',capsize=4,color=['#d88b35','#087f8c','#714d9a'][i])
 ax[1].set(yticks=range(3),yticklabels=['Population mean:\npartial parameters','Cohort mean:\nfixed parameters','Cohort mean:\npartial parameters'],xlim=(7.5,13),xlabel='Restricted response time (months)',title='B. Distinct conditional distributions')
 ax[1].invert_yaxis();save(fig,'figure_2_uncertainty')
 analytical={(r['scenario_id'],r['metric']):float(r['value']) for r in read('phase4','structural_analytical.csv')}
 fig,ax=plt.subplots(1,2,figsize=(10,4.3))
 order=['earliest_2','baseline','scheduled','onset_5','all_at_12'];labels=['All at month 2','Basal onset','Scheduled visits','Onset from month 5','All at month 12']
 vals=[analytical[s,'RM_R'] for s in order];ax[0].scatter(vals,range(5),color='#087f8c')
 for i,val in enumerate(vals):ax[0].text(val+.025,i,f'{val:.2f}',va='center',fontsize=9)
 ax[0].set(yticks=range(5),yticklabels=labels,xlim=(9.25,11.2),xlabel='Restricted response time (months)',title='A. Assumed response-onset scenarios')
 ax[0].invert_yaxis()
 ids=['baseline','direct_death_25','direct_death_50'];x=[0,25,50]
 for key,label,color in [('OS_60','Alive','#087f8c'),('D_60','All deaths','#555555'),('direct_deaths_population','Assumed direct deaths','#d88b35')]:
  ax[1].plot(x,[100*analytical[s,key] for s in ids],'o-',label=label,color=color,ms=4)
 ax[1].axvline(52.46580115187333,color='#999999',ls=':')
 ax[1].set(xlim=(-2,55),ylim=(0,65),xlabel='Assumed direct-death share (%)',ylabel='Expected fraction of the cohort at 60 (%)',title='B. Different pathways, same survival')
 ax[1].legend(loc='lower right',fontsize=8);save(fig,'figure_3_structures')
 fig,ax=plt.subplots(1,2,figsize=(10,4.3));v=np.linspace(0,60,601)
 dor_times=np.array([0,12,24,36,48,60]);dor=np.array([1,.811,.700,.587,.530,.511]);h=-np.diff(np.log(dor))/12
 idx=np.minimum(np.searchsorted(dor_times,v,side='right')-1,4);s=dor[idx]*np.exp(-h[idx]*(v-dor_times[idx]))
 ax[0].plot(v,s,color='#333333',lw=2,label='Latent pooled DOR, both scenarios')
 for eta,color in [(.75,'#d88b35'),(-.75,'#087f8c')]:
  ce=eta*6/132;cl=-eta*126/132
  ax[0].plot(v,s+ce*s*(1-s),ls=':',color=color,label=f'Early onset, eta={eta:+.2f}')
  ax[0].plot(v,s+cl*s*(1-s),ls='--',color=color,label=f'Late onset, eta={eta:+.2f}')
 ax[0].set(xlabel='Duration from response (months)',ylabel='Conditional DOR survival',ylim=(0,1.03),title='A. Same latent mixture, different DOR')
 ax[0].legend(fontsize=7.5)
 ids=['eligibility_half','baseline','eligibility_double']
 for key,label,color in [('PFS_M_60','Measurable subgroup','#087f8c'),('PFS_U_60','Outside measurable denominator','#d88b35')]:
  ax[1].plot(range(3),[100*analytical[s,key] for s in ids],'o-',color=color,label=label)
 ax[1].axhline(100*analytical['baseline','PFS_60'],color='#555555',ls='--',label='Whole cohort')
 ax[1].set(xticks=range(3),xticklabels=['0.5','1','2'],ylim=(0,60),xlabel=r'Assumed hazard multiplier $\xi$ in $C_U$',ylabel='60-month PFS (%)',title='B. Unidentified risk by eligibility')
 ax[1].legend(fontsize=7.5);save(fig,'figure_S1_dependence')
 print('Created four English figures in PNG, SVG and PDF')


if __name__=='__main__':main()
```
