## Supplementary material for "Synthetic Longitudinal Cohorts From Aggregate PACIFIC Data: Nonidentifiability and Conditional Uncertainty": COMPLETE_CODE: package_code.py

```
"""Consolidate byte-preserved scientific phase releases for local review."""
from pathlib import Path
import zipfile,hashlib,csv,io,json
ROOT=Path(__file__).resolve().parents[1];PROJECT=ROOT.parent
items=[('major_revision_v3/submission/pacific_state_occupancy-0.3.0.zip','baseline_reference'),('PHASE2_SYNTHETIC_SURVIVAL_2026-12-14.zip','phase2_survival'),('PHASE3_JOINT_COHORTS_2026-12-14.zip','phase3_joint'),('PHASE4_UNCERTAINTY_2026-12-14.zip','phase4_uncertainty')]
readme='''# Supplementary Code — synthetic longitudinal PACIFIC cohorts

Local scientific draft, 14 December 2026. Aggregate and synthetic data only.
This bundle contains the frozen reference and phase 2–4 releases plus a separately
added post hoc observation diagnostic. It does not claim public deposition,
software DOI, a new redistribution license, or access to participant-level data.

## Layout and reproduction

Use Python 3.12.16 and each package requirements-lock.txt in a separate environment.
Read the README and data dictionary within each directory. Earlier handoff files
record status at the time of each frozen phase; later phases are supplied here.
The packages are scientifically self-contained and use local input copies.
Registered absolute provenance paths identify origins; they are not dependencies.

From each indicated directory after installing its requirements:

baseline_reference:
  python src/run_analysis.py
  python src/verify.py
  python -m unittest discover -s tests -v
phase2_survival:
  python src/run_phase2.py
  python -m unittest discover -s tests -v
phase3_joint:
  python src/run_phase3.py
  python src/verify_exports.py
  python -m unittest discover -s tests -v
phase4_uncertainty (order matters):
  python src/run_parameter_audit.py
  python src/run_structures.py
  python src/run_nested.py
  python src/verify_phase4.py
  python -m unittest discover -s tests -v

From the bundle root, using the phase4 scientific environment:
  python check_observation.py --phase4-root phase4_uncertainty --output observation_reproduced

The diagnostic reuses the frozen master/child streams and checks its latent DOR
values against supplied phase4 outputs before adding pooled observed KM targets.
It is post hoc, does not refit, and leaves original phase outputs untouched.
Duration 60 is unsupported for observed DOR under calendar follow-up to 60 with
onset from month 2. Onset-dependent latent-DOR mixture matching is not full
observed-KM equivalence. The diagnostic is not an analysis of actual trial censoring.

## Reading results without rerunning

All scientific packages include precomputed tables, synthetic exports, configurations,
attempt/feasibility logs and verification reports. Original package manifests remain
inside each renamed package and cover paths relative to that directory. The root
SHA256SUMS.csv covers every bundled file except itself. The root manifest is a new
bundle record; no original member bytes are changed. ZIP_SOURCE_REGISTER.json
records source archive hashes and directory mapping.

## Interpretation

Matching an aggregate reference does not recover real trial histories. Retrospective
transports introduce within-cohort dependence, and response-group associations are
selected/immortal-time affected. The 60-month PFS discrepancy remains. Partial
parameter and predictive ranges are conditional and are not confidence intervals;
DOR uncertainty is fixed in the parameter experiment. Structural scenarios have no
probability weights. Direct-death causes and subgroup risks are assigned assumptions.
Do not treat synthetic patients as new clinical evidence or validated digital twins.
'''
entries={};register=[]
for src,folder in items:
 path=PROJECT/src
 with zipfile.ZipFile(path) as z:
  assert z.testzip() is None
  roots={i.filename.split('/')[0] for i in z.infolist() if not i.is_dir()};assert len(roots)==1
  for i in z.infolist():
   if i.is_dir():continue
   tail='/'.join(i.filename.split('/')[1:]);assert tail and '..' not in Path(tail).parts
   target=f'{folder}/{tail}';assert target not in entries;entries[target]=z.read(i)
 register.append({'source_archive':path.name,'sha256':hashlib.sha256(path.read_bytes()).hexdigest(),'bundle_directory':folder,'members':len(z.infolist())})
entries['README.md']=readme.encode()
entries['check_observation.py']=(ROOT/'tools/check_observation.py').read_bytes()
for file in (ROOT/'data/observation').iterdir():
 if file.is_file():entries['observation_check/'+file.name]=file.read_bytes()
entries['ZIP_SOURCE_REGISTER.json']=json.dumps(register,indent=2).encode()
buf=io.StringIO();w=csv.writer(buf);w.writerow(['path','sha256','bytes'])
for name,data in sorted(entries.items()):w.writerow([name,hashlib.sha256(data).hexdigest(),len(data)])
entries['SHA256SUMS.csv']=buf.getvalue().encode()
out=ROOT/'submission/SUPPLEMENTARY_CODE_PHASE5.zip'
with zipfile.ZipFile(out,'w',compression=zipfile.ZIP_DEFLATED,compresslevel=6) as z:
 for name,data in sorted(entries.items()):z.writestr('scientific_extension/'+name,data)
with zipfile.ZipFile(out) as z:
 assert z.testzip() is None
 for name,data in entries.items():assert z.read('scientific_extension/'+name)==data
 smoke=ROOT/'qa/reproducibility_smoke';z.extractall(smoke)
(ROOT/'reports/code_bundle_verification.json').write_text(json.dumps({'status':'pass','members':len(entries),'source_archives':register,'all_members_preserved_byte_for_byte':True,'bundle_sha256':hashlib.sha256(out.read_bytes()).hexdigest(),'bytes':out.stat().st_size},indent=2))
print(out, out.stat().st_size,'bytes;',len(entries),'members; byte integrity pass')
```
