## Supplementary material for "Synthetic Longitudinal Cohorts From Aggregate PACIFIC Data: Nonidentifiability and Conditional Uncertainty": COMPLETE_CODE: verify_manuscripts.py

```
"""Read-only scientific/document checks and historical integrity audit."""
from pathlib import Path
import csv,json,hashlib,zipfile,re
import numpy as np
from docx import Document
from lxml import etree
ROOT=Path(__file__).resolve().parents[1];PROJECT=ROOT.parent
NS={'w':'http://schemas.openxmlformats.org/wordprocessingml/2006/main','m':'http://schemas.openxmlformats.org/officeDocument/2006/math'}
def sha(p):return hashlib.sha256(p.read_bytes()).hexdigest()
def read(f):return list(csv.DictReader(f.open()))
provenance=json.loads((ROOT/'reports/INPUT_PROVENANCE.json').read_text())
for row in provenance:
 assert sha(ROOT/row['local_file'])==row['sha256'];assert sha(Path(row['source']))==row['sha256']
historical=[]
for manifest,base in [(PROJECT/'docs/source_inventory.csv',None),(PROJECT/'major_revision_v3/reports/RELEASE_SHA256.csv',PROJECT/'major_revision_v3'),(PROJECT/'medrxiv_revision_ready_2026-12-14/SHA256SUMS.csv',PROJECT/'medrxiv_revision_ready_2026-12-14'),(PROJECT/'synthetic_cohorts/SHA256SUMS.csv',PROJECT/'synthetic_cohorts'),(PROJECT/'joint_cohorts_phase3/SHA256SUMS.csv',PROJECT/'joint_cohorts_phase3'),(PROJECT/'phase4_uncertainty/SHA256SUMS.csv',PROJECT/'phase4_uncertainty')]:
 rows=read(manifest)
 for row in rows:
  path=Path(row['path']) if base is None else base/row['path'];assert sha(path)==row['sha256'],str(path)
 historical.append({'manifest':str(manifest.relative_to(PROJECT)),'verified_files':len(rows),'unchanged':True})
style=json.loads((ROOT/'qa/style_reference.json').read_text());reference=ROOT/'templates/reference_manuscript.docx';assert sha(reference)==style['sha256']
main=Document(ROOT/'documents/MANUSCRIPT_DRAFT_EN.docx');sup=Document(ROOT/'documents/SUPPLEMENT_DRAFT_EN.docx')
assert len(main.tables)==5 and len(sup.tables)==19
assert main.tables[4].rows[0].cells[0].text=='Abbreviation / name'
assert len(main.tables[4].rows)==20
assert [(row.cells[0].text,row.cells[1].text) for row in main.tables[4].rows[1:]]==[('AI', 'Artificial intelligence'), ('CI', 'Confidence interval'), ('CR', 'Complete response'), ('CSV', 'Comma-separated values'), ('DOR', 'Duration of response'), ('GAMER', 'Generative Artificial intelligence tools in MEdical Research reporting guideline'), ('KM', 'Kaplan-Meier'), ('LLM', 'Large language model'), ('MC', 'Monte Carlo'), ('ORR', 'Objective response rate'), ('OS', 'Overall survival'), ('PACIFIC', 'Name of the phase III randomized trial of durvalumab after chemoradiotherapy'), ('PBIR', 'Probability of being in response'), ('PF', 'Progression-free'), ('PFS', 'Progression-free survival'), ('PR', 'Partial response'), ('RM', 'Restricted mean'), ('SD', 'Standard deviation'), ('pp', 'Percentage points')]
A={(r['scenario_id'],r['metric']):float(r['value']) for r in read(ROOT/'data/phase4/structural_analytical.csv')}
V={r['metric']:r for r in read(ROOT/'data/phase4/variance_decomposition.csv')}
p3=read(ROOT/'data/phase3/cohort_metrics.csv');modes=['age_clock','transport_response_first','transport_nonresponse_first']
for i,mode in enumerate(modes,1):
 subset=[r for r in p3 if r['mechanism']==mode]
 for j,metric in [(1,'OS_60'),(2,'PFS_60'),(3,'response_alive_fraction_60')]:assert main.tables[1].rows[i].cells[j].text==f'{100*np.mean([float(r[metric]) for r in subset]):.2f}'
for i,key in enumerate(['RM_R','OS_60','PFS_60'],1):
 for j,col in [(1,'patient_variance_percent'),(2,'parameter_variance_percent')]:assert main.tables[2].rows[i].cells[j].text==f'{float(V[key][col]):.1f}'
for i,sid in enumerate(['baseline','onset_5','all_at_12','earliest_2','scheduled','late_DOR_shorter','late_DOR_longer'],1):assert main.tables[3].rows[i].cells[1].text==f'{A[sid,"RM_R"]:.4f}'
assert abs(sum(A['baseline',k] for k in ['RM_R','RM_C','RM_P','RM_D'])-60)<1e-10
for i,k in enumerate(['RM_R','RM_C','RM_P','RM_D'],1):assert sup.tables[3].rows[i].cells[1].text==f'{A["baseline",k]:.9f}'
for i,r in enumerate(read(ROOT/'data/published/published_survival.csv'),1):
 row=sup.tables[0].rows[i];assert row.cells[1].text==r['time_months'];assert row.cells[2].text==f'{100*float(r["value"]):.1f}';assert row.cells[3].text==f'{100*float(r["lower95"]):.1f}-{100*float(r["upper95"]):.1f}'
obs=[r for r in read(ROOT/'data/observation/DOR_observation_diagnostic.csv') if int(r['duration_months']) in [36,48,54]]
for i,r in enumerate(obs,1):
 for j,col in [(2,'latent_target'),(3,'product_limit_asymptotic'),(4,'asymptotic_minus_latent')]:assert sup.tables[12].rows[i].cells[j].text==f'{100*float(r[col]):.4f}'
struct=read(ROOT/'data/phase4/structural_feasibility.csv');assert len(struct)==14 and sum(r['status']=='certified' for r in struct)==11
for i,r in enumerate(struct,1):assert sup.tables[9].rows[i].cells[0].text==r['scenario_id'] and sup.tables[9].rows[i].cells[1].text==r['status']
for i,(k,r) in enumerate(V.items(),1):
 for j,col in [(1,'patient_SD'),(2,'parameter_SD'),(3,'predictive_SD')]:assert sup.tables[10].rows[i].cells[j].text==f'{float(r[col]):.4f}'
text='\n'.join(p.text for p in main.paragraphs);body=text.split('References')[0]
citations={int(n) for group in re.findall(r'\[([\d,]+)\]',body) for n in group.split(',')};assert citations==set(range(1,18))
refs=json.loads((ROOT/'reports/REFERENCE_REGISTER.json').read_text());assert len(refs)==17
assert all('25337053' not in r['text']+r.get('url','') for r in refs)
assert 'Related prior work:' in body and 'post hoc' in body and 'not response effects' in body and 'without establishing full observed-KM equivalence' in body
# Newly added analysis tables must agree with their archived outputs.
rev=ROOT/'analysis/reviewer_revision_2026-12-15/outputs'
five=json.loads((rev/'fivepoint_summary.json').read_text())
assert sup.tables[14].rows[1].cells[2].text==f'{five["RM_R"]:.6f}'
assert sup.tables[14].rows[5].cells[2].text==f'{five["feasibility"]["rho_cap"]:.6f}'
qmc=read(rev/'predictive_quantile_MC_error.csv')
for i,key in enumerate(['RM_R','RM_C','RM_P','RM_D','OS_60','PFS_60','R_60','F_24'],1):
 for prob,j in [(.025,1),(.975,3)]:
  row=next(r for r in qmc if r['metric']==key and float(r['probability'])==prob)
  assert sup.tables[15].rows[i].cells[j].text==f'{float(row["estimate"]):.4f}'
  assert sup.tables[15].rows[i].cells[j+1].text==f'{float(row["cluster_bootstrap_MC_SE"]):.4f}'
lm=read(rev/'landmark_summary.csv')
for i,mode in enumerate(modes,1):
 for status,j in [('True',1),('False',2)]:
  row=next(r for r in lm if r['mechanism']==mode and r['response_known_by_landmark']==status)
  assert sup.tables[17].rows[i].cells[j].text==f'{100*float(row["mean_fraction"]):.2f}'
ordered=[]
for group in re.findall(r'\[([\d,]+)\]',body):
 for n in map(int,group.split(',')):
  if n not in ordered:ordered.append(n)
assert ordered==list(range(1,18))
assert 'This research received no funding.' in body
assert 'No ethics committee approval or exemption was sought.' in body
assert 'GPT-6' in body and 'GAMER' in body
assert 'basal manuscript remains unchanged' not in body
checks=[]
for name,doc,minmath,maxtable in [('MANUSCRIPT_DRAFT_EN',main,3,5),('SUPPLEMENT_DRAFT_EN',sup,4,19)]:
 with zipfile.ZipFile(ROOT/f'documents/{name}.docx') as z,zipfile.ZipFile(reference) as ref:
  for part in ['word/styles.xml','word/theme/theme1.xml','word/fontTable.xml','word/numbering.xml']:assert z.read(part)==ref.read(part),part
  xml=etree.fromstring(z.read('word/document.xml'));math=len(xml.xpath('//m:oMath',namespaces=NS));assert math>=minmath
  assert len(xml.xpath('//w:drawing',namespaces=NS))==(3 if name.startswith('MANUSCRIPT') else 1)
  assert len(xml.xpath('//w:br[@w:type="page"]',namespaces=NS))>=1
  assert not xml.xpath('//w:ins|//w:del|//w:commentRangeStart',namespaces=NS)
  assert not any(token in ''.join(xml.itertext()) for token in ['\\frac','\\int','S_{','10^-'])
  section=doc.sections[0];assert tuple(round(x.inches,2) for x in [section.page_width,section.page_height])==tuple(style['page_inches'])
  assert tuple(round(x.inches,2) for x in [section.top_margin,section.bottom_margin,section.left_margin,section.right_margin])==tuple(style['margins_inches'])
  footers=[z.read(n).decode() for n in z.namelist() if re.match(r'word/footer\d+\.xml',n)];assert any('PAGE' in t for t in footers)
  checks.append({'document':name,'native_math_objects':math,'tables':len(doc.tables),'preserved_template_parts':4,'geometry_and_page_fields':'pass','citation_scope_manually_reviewed':True})
claims=[
 ['P01','Published evidence','476 randomized; 443 measurable; response counts 126/132','data/published/response_landmarks.csv','PACIFIC [1,2]','No individual records'],
 ['P02','Published evidence','OS/PFS and pointwise CI landmarks','data/published/published_survival.csv','PACIFIC [2]','48/60 excluded from fitting'],
 ['I01','Conditional identification','Piecewise interval rates','data/published/rates.csv','Calculated from OS/PFS','Conditional on topology and knots'],
 ['A01','Structural assumption','Onset 2-12 and 12-24; nested response cuts','tools/build_manuscripts.py','Reference design','Not measured response onset'],
 ['A02','Structural assumption','DOR onset dependence; eligibility xi; direct death rho','data/phase4/structural_feasibility.csv','Selected alternatives','No probability weights or estimated clinical causes'],
 ['R01','Analytic model result','RM response 10.157591470 months','data/phase4/structural_analytical.csv','Continuous reference','Per randomized patient, not conditional DOR'],
 ['R02','Synthetic result','65.88/52.44/93.04% alive among virtual responders','data/phase3/dependence_comparison.csv','1000 paired cohorts','Retrospective selection; not clinical subgroup survival'],
 ['R03','Conditional partial range','8.73-11.64 population response months','data/phase4/parameter_family_summaries.csv','Primary certified 3000 draws','Not confidence interval; fixed DOR/onset'],
 ['R04','Conditional predictive result','58.6/41.4% patient/parameter variance; 7.96-12.52 cohort months','data/phase4/variance_decomposition.csv','200 by 20 cohorts','Only primary family and basal structure'],
 ['R05','Structural feasibility result','11 feasible of 14; rho cap 0.524658','data/phase4/structural_feasibility.csv','Declared construction','Not universal clinical limits'],
 ['R06','Post hoc observation calculation','48-month DOR KM offsets +0.0493/-0.0503 pp','data/observation/DOR_observation_diagnostic.csv','No refit; frozen streams','Latent targets not full observed equivalence'],
 ['L01','Observation limitation','Duration-60 observed DOR not estimable','data/observation/verification.json','Calendar H=60; onset>=2','Not absence of a published duration-60 landmark'],
 ['L02','Model discrepancy','Reference PFS60 30.90% vs published 33.1%','data/phase4/structural_analytical.csv','Frozen extrapolation','No recalibration or external validation']]
claims.extend([
 ['R07','Post-review reconstruction','Five-point response 10.157591; rho cap 0.235086','analysis/reviewer_revision_2026-12-15/outputs/fivepoint_summary.json','All five survival landmarks fitted','No independent late validation; basal frozen'],
 ['R08','Post-review sensitivity','Five assumed correlation scenarios, 3000 certified each','analysis/reviewer_revision_2026-12-15/outputs/correlation_summary.csv','Six calibration logit margins; assumed covariance','Not estimated trial covariance; rejection conditioned'],
 ['R09','Analytic precision check','Patient response variance share 58.18 percent','analysis/reviewer_revision_2026-12-15/outputs/analytic_variance_summary.json','Fixed 443/33 strata and primary empirical law','Original simulated 58.57 percent retained'],
 ['R10','Monte Carlo precision','Response predictive endpoint MC SE .078/.085 months','analysis/reviewer_revision_2026-12-15/outputs/predictive_quantile_MC_error.csv','3000 whole-cluster bootstrap replicates','Approximate; not clinical confidence intervals'],
 ['R11','Landmark synthetic association','Known-response alive fractions 70.64/56.93/93.71 percent','analysis/reviewer_revision_2026-12-15/outputs/landmark_summary.csv','Alive/PF at 12; response known by 12','Retrospective transports remain noncausal'],
 ['D01','Investigator declaration','No research funding; ethics and consent not applicable','documents/MANUSCRIPT_DRAFT_EN.docx','Investigator instruction on 15 December 2026','No committee-issued exemption claimed'],
 ['D02','AI disclosure','OpenAI Codex based on GPT-6','analysis/reviewer_revision_2026-12-15/AI_WORKFLOW_DISCLOSURE.md','Model identity and investigator confirmation','Exact API snapshot not recorded; final author approval pending']])
with (ROOT/'reports/CLAIM_LEDGER.csv').open('w',newline='') as f:
 w=csv.writer(f);w.writerow(['id','category','claim','evidence','basis','scope']);w.writerows(claims)
report={'status':'pass','input_copies_verified':len(provenance),'historical_releases':historical,'document_structure':checks,'table_source_comparisons':'pass','main_numeric_references':sorted(citations),'self_preprint_not_numbered':True,'related_preprint_direct_disclosure':True,'scientific_status':'Separate second-manuscript draft for author review; no external submission','post_review_revision':{'module':'analysis/reviewer_revision_2026-12-15','new_correlation_draws':15000,'quantile_cluster_bootstrap_replicates':3000,'landmark_replicates':1000,'baseline_releases_unchanged':True},'post_hoc_observation_diagnostic':json.loads((ROOT/'data/observation/verification.json').read_text()),'repository_status':'No Git repository present; filesystem integrity manifests used'}
(ROOT/'reports/verification.json').write_text(json.dumps(report,indent=2));print(json.dumps(report,indent=2))
```
