## Supplementary material for "Synthetic Longitudinal Cohorts From Aggregate PACIFIC Data: Nonidentifiability and Conditional Uncertainty": COMPLETE_CODE: README.md

# Complete code for Synthetic Longitudinal Cohorts From Aggregate PACIFIC Data

Version: 15 December 2026. Prepared locally; not a claim of public deposition.

## Contents

scientific/: frozen aggregate reference (0.3.0), phase 2 survival generator,
phase 3 response-age generator and paired death transports, phase 4 structural
and partial-parameter uncertainty, observation-layer diagnostic, and the new
post-review module. Source, tests, aggregate inputs, synthetic outputs, numerical
configurations, seeds, attempt logs and verification reports are included.
Read scientific/README.md and scientific/reviewer_revision/README.md.

manuscript_authoring/: current scripts to generate figures, tables and English
DOCX documents, with their local inputs, figures and template. It includes a
copy of the post-review module so the document builder resolves its local paths.
The two module copies must be identical and are checked by verify_archive.py.
Historical one-off editorial scripts are supplied for traceability; they must
not be rerun as a pipeline over the current revised documents.

release_tools/: source of the archive builder. Rebuilding the archive requires
the project release layout; this is packaging code, not a scientific dependency.

## Quick checks after extraction

From the PACIFIC_COMPLETE_CODE directory, in Python 3.12 with the scientific
requirements installed:

python verify_archive.py
python -m unittest discover -s scientific/phase2_survival/tests -v
python -m unittest discover -s scientific/phase3_joint/tests -v
python -m unittest discover -s scientific/phase4_uncertainty/tests -v
python -m unittest discover -s scientific/reviewer_revision/tests -v

There are 45 distinct scientific tests (11 + 11 + 15 + 8). Their passing checks
implementation under assumptions and does not establish clinical validity.
Use each scientific package README for full regeneration commands and order.
Large simulations need more time and disk space than the tests. Run components
in separate processes to avoid identically named historical Python modules.
Use a working copy: regeneration overwrites outputs within that extracted copy.

## Rebuild figures and editable documents

Install the scientific dependencies plus manuscript_authoring/requirements-authoring.txt.
From manuscript_authoring/:

python -c "from pathlib import Path; [Path(p).mkdir(exist_ok=True) for p in ['documents','reports','figures']]"
python tools/make_figures.py
python tools/build_manuscripts.py

The document builder uses the frozen numerical outputs; it does not rerun or
refit the simulations. tools/check_observation.py accepts a --phase4-root path
and --output directory, as documented in scientific/README.md.

The original tools/verify_manuscripts.py is retained unchanged as a workspace
historical-integrity audit. It checks other original releases and absolute
provenance locations, so it is not the portable archive verifier. Use the root
verify_archive.py for local member integrity and the scientific tests above.
PDF rendering used LibreOffice through the Codex document renderer; those
third-party executables and vendor tooling are external dependencies, not
project scientific code or files redistributed in this archive.

## Scope and permissions

Only aggregate summaries and generated synthetic records are included. No real
participant-level clinical records or third-party source-publication PDFs are
included. Absolute paths in historical provenance are origin metadata, not
required dependencies for scientific regeneration or document building.

The basal preprint and frozen phase releases remain distinct. The post-review
five-point reconstruction is a separate fit, not independent validation at its
fitted later points. Correlations are assumed; no trial covariance is recovered.
Synthetic records are not additional trial evidence or validated digital twins.

Existing package license notices are preserved. No new blanket license is
assigned here. Authors should select the appropriate release license and a
persistent repository/DOI when making the materials publicly available.
The ZIP itself is a local deliverable and does not make the code public.

Sharing code central to results supports reproducibility; for a publishing-policy
example see https://www.nature.com/nature-portfolio/editorial-policies/reporting-standards .
