## Supplementary material for "Synthetic Longitudinal Cohorts From Aggregate PACIFIC Data: Nonidentifiability and Conditional Uncertainty": COMPLETE_CODE: DATA_DICTIONARY.md

# Evidence, inputs and assumptions

| Object | Evidence status | Time / denominator | Use |
|---|---|---|---|
| OS/PFS landmarks and pointwise 95% CIs | Published: Spigel et al., JCO 2022, Figure 2 | Randomization; 476 | Fit at 12/24/36; reserved checks 48/60 |
| Initial responses: 126, including 6 CR and 120 PR | Published: Antonia et al., NEJM 2017, Table 2 | Analysis cut, not onset; 443 measurable | Count-based response sampling |
| Mature responses: 132, including unconfirmed | Published: Spigel et al., Table A2 | Analysis cut; 443 measurable | Count-based response sampling |
| DOR survival 81.1,70.0,58.7,53.0,51.1% | Published: Spigel et al., Table A2 | 12/24/36/48/60 months after response; 132 responders | Fixed conditional curve |
| 126/476 and 132/476 | Derived from published counts | Whole randomized cohort | Primary documented-response mass |
| Response onset at assumed months 2/12/24 | Structural assumption | Randomization time | Interpolation of onset mass |
| Exponential DOR interpolation, onset stationarity | Structural assumption | Duration since response | Convolution |
| Nested response categories and landmark independence | Unobserved dependence assumptions | Across analysis cuts / same patients | Partial uncertainty only |
| Three λ and μ pairs | Identifiable conditional on chosen topology and intervals | Per month | Effective survival accounting rates |
| R,C,P,D; restricted areas; all sampled percentiles | Calculated / simulated model results | Per randomized patient to month 60 | Not observed patient trajectories |
| PACIFIC-R five-year OS/rwPFS | Published contextual evidence | First durvalumab infusion | No calibration or model-error calculation |

CSV survival columns: endpoint, time_months, value, lower95, upper95, role, source. Probabilities are proportions; intervals are pointwise, not joint. Response columns: measure, time_months, value, lower95, upper95, denominator, numerator, source, time_axis. Empty cells mean unavailable/not applicable. ORR analysis cuts have blank time_months because median follow-up is not an onset date. DOR time_axis is duration_since_response.

Source-transcription correction in this new derived copy: initial ORR upper CI is 0.329 (Antonia Table 2), replacing 0.328 in the earlier archived transcription. This does not affect the count-based sampler or numerical estimates. Earlier input files remain unchanged. No missing DOR intervals or covariance values were invented.

Primary sources: [Antonia 2017](https://doi.org/10.1056/NEJMoa1709937), [Spigel 2022](https://doi.org/10.1200/JCO.21.01308), [Girard 2026](https://doi.org/10.1016/j.esmoop.2026.106070), [trial endpoint definitions](https://www.clinicaltrialsregister.eu/ctr-search/trial/2014-000336-42/results). OS 49.7% and PFS 35.0% at 48 months were checked directly on Spigel Figure 2, original PDF page 5.
