## Supplementary material for "Synthetic Longitudinal Cohorts From Aggregate PACIFIC Data: Nonidentifiability and Conditional Uncertainty": COMPLETE_CODE: README.md

# PACIFIC state occupancy 0.3.0

Reconstruction of response and survival state occupancy from published aggregate data. This package accompanies *Response and Survival State Occupancy After Durvalumab in PACIFIC: Reconstruction From Published Aggregate Data*.

## Run

Python 3.12.16 was used; exact scientific dependencies are in `requirements-lock.txt`. From this directory:

```sh
python -m venv .venv
.venv/bin/python -m pip install -r requirements-lock.txt
.venv/bin/python src/run_analysis.py
.venv/bin/python src/verify.py
.venv/bin/python -m unittest discover -s tests -v
```

The analysis regenerates `results/` and figures; the verifier writes `reports/verification.json`. Supplied results permit inspection without installing software. Test cases that examine accepted parameters require those results and the verification report. The verification stage recomputes all 15,000 accepted draws independently using matrix exponentials and separately constructed response kernels.

## Specification and provenance

`configs/analysis.json` records the frozen scientific specification of this release. The seed, number of draws and family list control execution. Grid geometry, response counts, onset knots and DOR constants are also encoded in the implementation for this fixed analysis; the configuration is not a general model editor. Tests check their consistency with the archived input table. Changing the scientific model requires updating code, configuration, input provenance, and verification together.

`data/pacific_survival_landmarks.csv` supplies OS/PFS point estimates and pointwise intervals. Its historical `derivation` role means calibration; `validation` means a reserved same-cohort extrapolation check, not external validation. Only months 12/24/36 enter the basal fit. Response counts and DOR are archived in `data/pacific_response_landmarks.csv`; `src/core.py` encodes the DOR curve and `src/run_analysis.py` the exact count ratios. `data/pacific_r_external.csv` is contextual evidence, not a calibration input. See `DATA_DICTIONARY.md`.

The survival core derives from recovered project code, with a bounded feasibility-aware rate solver. The analysis and independent verifier implement the accompanying manuscript. All original project files were preserved outside this package. No individual patient records or synthetic patient trajectories are included.

## Estimand and uncertainty

Primary response anchors are 126/476 and 132/476: represented documented response per randomized durvalumab patient. The 33 patients outside the measurable-disease denominator have no represented documented response under this convention; biological nonresponse is not established. The historical mixed-denominator convention is retained only as sensitivity analysis.

The primary assumed joint response model is Dirichlet(126.5,6.5,311.5) among 443 patients, scaled by 443/476. Nesting and an onset-invariant DOR curve are assumptions. Six OS/PFS landmarks are sampled independently on the logit scale; their true covariance is unknown. All main draws require nonnegative occupancies and residual PFS-event flow. Every attempt records its first failed check. The occupancy-only comparator deliberately omits the flow restriction; independent verification finds 883 of its 3,000 retained draws incompatible with that additional mechanism.

Five families each retain 3,000 draws using seed 20260729. Their percentiles are conditional partial plausibility summaries, not confidence intervals or calibrated posterior credible intervals. DOR and response-onset form remain fixed. Survival rates and patient-level dependence are not identified beyond the selected accounting structure.

## Expected primary results

Response 10.1608941534 months; residual PF 18.4457219572; alive after a PFS event 10.7072720924; death occupancy 20.6861117970. Total 60 months. Response is 35.5194% of modeled PF time. Main partial response range: 8.7284438164–11.6459332541 months. Reserved-landmark RMSE: OS 0.5994448066 and PFS 1.5563322167 percentage points.

`draws_*.csv` contains accepted parameters and restricted times; `attempts_*.csv` contains sequential rejection accounting; `diagnostics_*.json` contains totals. `uncertainty_summary.csv` gives all state/family percentiles. `deterministic_sensitivity.csv` labels post hoc scenarios. DOR duration is measured from response; OS/PFS and occupancy from randomization. Censoring is not a clinical transition. PFS-event flow is not clinical progression incidence, and the effective death rate is not observed post-progression mortality.

## Citation and release status

Citation metadata is in `CITATION.cff`. No software DOI or public v3 upload is claimed. This is a local release prepared for author-approved deposition. No new redistribution license has been assigned; the rights holders must select one before public distribution. Package checksums are in `SHA256SUMS.csv`.
