## Supplementary material for "Synthetic Longitudinal Cohorts From Aggregate PACIFIC Data: Nonidentifiability and Conditional Uncertainty": COMPLETE_CODE: core.py

```
#!/usr/bin/env python3
"""Aggregate-data response-augmented state-occupancy model for PACIFIC."""

from __future__ import annotations

import csv
import math
import json
from collections import Counter
import os
from pathlib import Path

import numpy as np

ROOT = Path(__file__).resolve().parents[1]
DATA = ROOT / "data"
RESULTS = ROOT / "results"
FIGURES = RESULTS / "figures"
os.environ.setdefault("MPLCONFIGDIR", str(ROOT / ".cache" / "matplotlib"))
os.environ.setdefault("XDG_CACHE_HOME", str(ROOT / ".cache"))

import matplotlib

matplotlib.use("Agg")
import matplotlib.pyplot as plt


def read_csv(path: Path) -> list[dict]:
    with path.open(newline="", encoding="utf-8") as handle:
        return list(csv.DictReader(handle))


def write_csv(path: Path, fieldnames: list[str], rows: list[dict]) -> None:
    path.parent.mkdir(parents=True, exist_ok=True)
    with path.open("w", newline="", encoding="utf-8") as handle:
        writer = csv.DictWriter(handle, fieldnames=fieldnames)
        writer.writeheader()
        writer.writerows(rows)


def propagate(state: np.ndarray, lam: float, mu: float, months: float) -> np.ndarray:
    """Exact propagation of [progression-free, progressed, death]."""
    f0, p0, _ = map(float, state)
    ef, em = math.exp(-lam * months), math.exp(-mu * months)
    f = f0 * ef
    if abs(mu - lam) < 1e-10:
        p = (p0 + f0 * lam * months) * em
    else:
        p = p0 * em + f0 * lam * (ef - em) / (mu - lam)
    return np.array([f, p, 1.0 - f - p])


class InfeasibleModelError(ValueError):
    """The requested landmarks have no admissible finite-rate solution."""


def solve_mu(start: np.ndarray, lam: float, duration: float, target_os: float) -> float:
    start = np.asarray(start, dtype=float)
    if (start.shape != (3,) or not np.all(np.isfinite(start))
            or np.min(start) < -1e-12 or abs(start.sum()-1) > 1e-10
            or not math.isfinite(lam) or lam < 0
            or not math.isfinite(duration) or duration <= 0
            or not math.isfinite(target_os)):
        raise InfeasibleModelError("Invalid state, rate, duration, or OS target.")
    upper = float(start[:2].sum())
    lower = float(start[0] * math.exp(-lam * duration))
    if target_os > upper or target_os < lower:
        raise InfeasibleModelError("OS target outside the attainable interval.")
    if target_os == upper:
        return 0.0
    if target_os == lower:
        raise InfeasibleModelError("OS target requires an infinite death rate.")
    lo, hi = 0.0, 0.25
    for _ in range(60):
        if propagate(start, lam, hi, duration)[:2].sum() <= target_os:
            break
        hi *= 2
    else:
        raise InfeasibleModelError("No finite death-rate bracket found.")
    for _ in range(100):
        mid = (lo + hi) / 2
        if propagate(start, lam, mid, duration)[:2].sum() > target_os:
            lo = mid
        else:
            hi = mid
    mu = (lo + hi) / 2
    if abs(propagate(start, lam, mu, duration)[:2].sum()-target_os) > 1e-10:
        raise InfeasibleModelError("Death-rate calibration residual exceeds tolerance.")
    return mu


def fit_survival(rows: list[dict]) -> list[dict]:
    lm = {(r["endpoint"], int(r["time_months"])): float(r["value"]) for r in rows}
    for endpoint in ("OS", "PFS"):
        previous = 1.0
        for time in (12, 24, 36):
            if (endpoint, time) not in lm:
                raise InfeasibleModelError("Missing calibration landmark.")
            value = lm[(endpoint, time)]
            if not math.isfinite(value) or not 0 < value <= previous:
                raise InfeasibleModelError("Landmarks must be finite, positive, and nonincreasing.")
            previous = value
    if any(lm[("PFS", t)] > lm[("OS", t)] for t in (12, 24, 36)):
        raise InfeasibleModelError("PFS exceeds OS at a calibration landmark.")
    state = np.array([1.0, 0.0, 0.0])
    model, start = [], 0
    for end in (12, 24, 36):
        duration = end - start
        pfs = lm[("PFS", end)]
        os_value = lm[("OS", end)]
        lam = -math.log(pfs / state[0]) / duration
        mu = solve_mu(state, lam, duration, os_value)
        model.append({"start": start, "end": end, "lambda": lam, "mu": mu})
        state = propagate(state, lam, mu, duration)
        start = end
    model[-1]["end"] = None
    return model


def survival_state(model: list[dict], month: float) -> np.ndarray:
    state = np.array([1.0, 0.0, 0.0])
    for interval in model:
        if month <= interval["start"]:
            break
        duration = month - interval["start"]
        if interval["end"] is not None:
            duration = min(month, interval["end"]) - interval["start"]
        state = propagate(state, interval["lambda"], interval["mu"], duration)
        if interval["end"] is None or month <= interval["end"]:
            break
    return state


DOR_TIMES = np.array([0, 12, 24, 36, 48, 60], dtype=float)
DOR_VALUES = np.array([1.000, 0.811, 0.700, 0.587, 0.530, 0.511], dtype=float)
DOR_HAZARDS = -np.diff(np.log(DOR_VALUES)) / 12.0


def dor_survival(duration: float | np.ndarray) -> np.ndarray:
    x = np.atleast_1d(np.asarray(duration, dtype=float))
    out = np.ones_like(x)
    for j, value in enumerate(x):
        if value <= 0:
            out[j] = 1.0
            continue
        log_s = 0.0
        left = 0.0
        for i, hazard in enumerate(DOR_HAZARDS):
            right = DOR_TIMES[i + 1]
            span = min(value, right) - left
            if span > 0:
                log_s -= hazard * span
            left = right
            if value <= right:
                break
        if value > 60:
            log_s -= DOR_HAZARDS[-1] * (value - 60)
        out[j] = math.exp(log_s)
    return out


def cumulative_response(
    month: np.ndarray,
    scenario: str,
    initial_orr: float = 126 / 476,
    mature_orr: float = 132 / 476,
) -> np.ndarray:
    """Assumed cumulative response-detection curve; not an observed KM curve."""
    t = np.asarray(month, dtype=float)
    if scenario == "early":
        return np.where(t < 2, 0.0, mature_orr)
    if scenario == "primary":
        return np.piecewise(
            t,
            [t < 2, (t >= 2) & (t < 12), (t >= 12) & (t < 24), t >= 24],
            [
                0.0,
                lambda z: initial_orr * (z - 2) / 10,
                lambda z: initial_orr + (mature_orr - initial_orr) * (z - 12) / 12,
                mature_orr,
            ],
        )
    if scenario == "assessment_step":
        visits = np.array([2, 4, 6, 8, 10, 12, 15, 18, 21, 24], dtype=float)
        levels = np.concatenate(
            [
                initial_orr * np.arange(1, 7) / 6,
                initial_orr + (mature_orr - initial_orr) * np.arange(1, 5) / 4,
            ]
        )
        indices = np.searchsorted(visits, t, side="right") - 1
        return np.where(indices < 0, 0.0, levels[np.maximum(indices, 0)])
    raise KeyError(scenario)


def response_occupancy(
    grid: np.ndarray,
    scenario: str,
    initial_orr: float = 126 / 476,
    mature_orr: float = 132 / 476,
) -> np.ndarray:
    f = cumulative_response(grid, scenario, initial_orr, mature_orr)
    increments = np.diff(f, prepend=0)
    response = np.zeros_like(grid)
    for i, time in enumerate(grid):
        ages = time - grid[: i + 1]
        response[i] = float(np.sum(increments[: i + 1] * dor_survival(ages)))
    return response


def state_curves(model: list[dict], grid: np.ndarray, scenario: str) -> dict[str, np.ndarray]:
    survival = np.array([survival_state(model, t) for t in grid])
    response = response_occupancy(grid, scenario)
    pfs = survival[:, 0]
    if np.any(response > pfs + 1e-10):
        raise ValueError("Response occupancy exceeds PFS.")
    return {
        "objective_response": response,
        "disease_control_without_response": pfs - response,
        "progressed": survival[:, 1],
        "death": survival[:, 2],
        "OS": survival[:, :2].sum(axis=1),
        "PFS": pfs,
    }


def integrate(curve: np.ndarray, grid: np.ndarray, horizon: float) -> float:
    use = grid <= horizon + 1e-12
    return float(np.trapezoid(curve[use], grid[use]))


def logit(value: float) -> float:
    return math.log(value / (1.0 - value))


def inv_logit(value: float) -> float:
    return 1.0 / (1.0 + math.exp(-value))


def sample_landmark(row: dict, rng: np.random.Generator) -> float:
    """Sample a published landmark on the logit scale from its pointwise 95% CI."""
    lower = float(row["lower95"])
    upper = float(row["upper95"])
    standard_error = (logit(upper) - logit(lower)) / (2 * 1.96)
    return inv_logit(rng.normal(logit(float(row["value"])), standard_error))


def validate_draw_curves(survival, response, grid, tolerance=1e-10):
    """Reject impossible marginal curves, never clip them or repair their order."""
    survival = np.asarray(survival)
    response = np.asarray(response)
    if (survival.shape != (len(grid), 3) or response.shape != (len(grid),)
            or not np.all(np.isfinite(survival)) or not np.all(np.isfinite(response))):
        return "nonfinite_or_invalid_shape"
    if np.min(survival) < -tolerance or np.max(abs(survival.sum(axis=1)-1)) > tolerance:
        return "invalid_survival_occupancy"
    if np.min(response) < -tolerance:
        return "negative_response"
    if np.max(response-survival[:, 0]) > tolerance:
        return "response_above_PFS"
    states = np.column_stack([response, survival[:, 0]-response, survival[:, 1:]])
    if np.min(states) < -tolerance or np.max(abs(states.sum(axis=1)-1)) > tolerance:
        return "invalid_augmented_occupancy"
    if abs(sum(integrate(states[:, j], grid, 60) for j in range(4))-60) > 1e-8:
        return "restricted_times_not_summing_to_horizon"
    return None
```
