## Supplementary material for "Synthetic Longitudinal Cohorts From Aggregate PACIFIC Data: Nonidentifiability and Conditional Uncertainty": COMPLETE_CODE: run_analysis.py

```
"""Aggregate PACIFIC state occupancy. No individual patient histories generated."""
from pathlib import Path
import csv,json,math,os,sys,platform
from collections import Counter
import numpy as np
from scipy.stats import beta
from scipy.integrate import quad
import core as c
ROOT=Path(__file__).resolve().parents[1]
CONFIG=json.loads((ROOT/'configs/analysis.json').read_text())
OUT=ROOT/'results';FIG=OUT/'figures';OUT.mkdir(exist_ok=True);FIG.mkdir(exist_ok=True)
G=np.arange(1201)*.05
STATES=['response','control','post_pfs_event','death']

def save(name,rows):
 c.write_csv(OUT/name,list(dict.fromkeys(k for r in rows for k in r)),rows)

def survival_grid(model,grid=G):
 s=np.tile([1.,0,0],(len(grid),1))
 for x in model:
  dt=np.maximum(0,grid-x['start'])
  if x['end'] is not None:dt=np.minimum(dt,x['end']-x['start'])
  lam,mu=x['lambda'],x['mu'];ef=np.exp(-lam*dt);em=np.exp(-mu*dt)
  pf=s[:,0]*ef
  p=(s[:,1]+s[:,0]*lam*dt)*em if abs(mu-lam)<1e-10 else s[:,1]*em+s[:,0]*lam*(ef-em)/(mu-lam)
  s=np.column_stack([pf,p,1-pf-p])
 return s

def onset(grid,a,b,start=2):
 return np.where(grid<start,0,np.where(grid<12,a*(grid-start)/(12-start),np.where(grid<24,a+(b-a)*(grid-12)/12,b)))

DOR=c.dor_survival(G)
HR=c.DOR_HAZARDS[np.minimum(np.arange(len(G))//240,4)]
HL=c.DOR_HAZARDS[np.minimum(np.maximum(0,np.arange(len(G))-1)//240,4)].copy();HL[0]=0

def kernels(a,b):
 inc=np.diff(onset(G,a,b),prepend=0.)
 return tuple(np.convolve(inc,weight)[:len(G)] for weight in [DOR,DOR*HR,DOR*HL])
BASE_I=kernels(1.,0.);BASE_M=kernels(0.,1.)

def lam_grid(model,left=False):
 idx=np.searchsorted([x['start'] for x in model],G,side='left' if left else 'right')-1
 return np.array([model[max(0,i)]['lambda'] for i in idx])

def response_flows(a,b):return tuple(a*x+b*y for x,y in zip(BASE_I,BASE_M))

def admissibility(model,s,a,b,flow=True):
 if not 0<=a<=b<=1:return 'response_anchor_order'
 r,er,el=response_flows(a,b)
 reason=c.validate_draw_curves(s,r,G)
 if reason:return reason
 if flow:
  if min(np.min(lam_grid(model)*s[:,0]-er),np.min(lam_grid(model,True)*s[:,0]-el)) < -1e-10:
   return 'incompatible_PFS_exit_flow'
 return None

def dor_area(lo,hi):
 total=0.
 for j,h in enumerate(c.DOR_HAZARDS):
  a=max(lo,12*j);b=min(hi,12*(j+1))
  if b>a:total+=c.DOR_VALUES[j]*(np.exp(-h*(a-12*j))-np.exp(-h*(b-12*j)))/h
 return float(total)

def continuous_response(t,a,b,start=2):
 return sum(w*dor_area(max(0,t-hi),t-lo) for lo,hi,w in [(start,12,a/(12-start)),(12,24,(b-a)/12)] if t>lo)

def continuous_exit(t,a,b,start=2):
 return sum(w*float(c.dor_survival(max(0,t-hi))[0]-c.dor_survival(t-lo)[0]) for lo,hi,w in [(start,12,a/(12-start)),(12,24,(b-a)/12)] if t>lo)

def five_point_fit(rows):
 lookup={(r['endpoint'],int(r['time_months'])):float(r['value']) for r in rows}
 s=np.array([1.,0,0]);model=[];start=0
 for end in [12,24,36,48,60]:
  lam=-np.log(lookup['PFS',end]/s[0])/(end-start)
  mu=c.solve_mu(s,float(lam),end-start,lookup['OS',end])
  model.append(dict(start=start,end=end,**{'lambda':float(lam),'mu':mu}))
  s=c.propagate(s,lam,mu,end-start);start=end
 model[-1]['end']=None
 return model

def simulate_uncertainty(rows,family):
 rng=np.random.default_rng(CONFIG['seed'])
 deriv=sorted([r for r in rows if r['role']=='derivation'],key=lambda r:(0 if r['endpoint']=='OS' else 1,int(r['time_months'])))
 accepted=[];attempts=[];reasons=Counter();count=0
 while len(accepted)<CONFIG['accepted_draws'] and count<300000:
  count+=1;sampled=[];record=dict(attempt=count,family=family,status='')
  for r in deriv:
   value=c.sample_landmark(r,rng);sampled.append(dict(r,value=value));record[f"{r['endpoint']}_{r['time_months']}"]=value
  by={e:[float(r['value']) for r in sampled if r['endpoint']==e] for e in ['OS','PFS']}
  reason=None
  if any(np.any(np.diff(by[e])>=0) for e in by):reason='nonmonotone_landmarks'
  elif any(a>b for a,b in zip(by['PFS'],by['OS'])):reason='PFS_above_OS'
  if reason:
   reasons[reason]+=1;record['status']=reason;attempts.append(record);continue
  if family in ['nested_jeffreys','nested_marginal_only']:
   p=rng.dirichlet([126.5,6.5,311.5]);a,b=p[0],p[0]+p[1]
  elif family=='common_quantile':
   u=rng.uniform();a=beta.ppf(u,126.5,317.5);b=beta.ppf(u,132.5,311.5)
  elif family=='overlap_100':
   p=rng.dirichlet([100.5,26.5,32.5,285.5]);a,b=p[0]+p[1],p[0]+p[2]
  elif family=='independent_ordered':a,b=rng.beta(126.5,317.5),rng.beta(132.5,311.5)
  else:raise ValueError(family)
  record.update(orr_initial_measurable=float(a),orr_mature_measurable=float(b))
  ai,bi=float(a*443/476),float(b*443/476)
  if a>b:reason='response_anchor_order'
  else:
   try:model=c.fit_survival(sampled)
   except c.InfeasibleModelError:reason='no_finite_nonnegative_rate_solution'
   else:
    s=survival_grid(model);reason=admissibility(model,s,ai,bi,flow=family!='nested_marginal_only')
  if reason:
   reasons[reason]+=1;record['status']=reason;attempts.append(record);continue
  r,er,el=response_flows(ai,bi);occ=np.column_stack([r,s[:,0]-r,s[:,1:]])
  rm=np.trapezoid(occ,G,axis=0)
  rec={**record,'status':'accepted','draw':len(accepted)+1,'orr_initial_ITT':ai,'orr_mature_ITT':bi}
  for j,x in enumerate(model,1):rec[f'lambda_{j}']=x['lambda'];rec[f'mu_{j}']=x['mu']
  rec.update({state:float(v) for state,v in zip(STATES,rm)})
  rec.update(min_control=float(np.min(occ[:,1])),minimum_exit_flow=float(min(np.min(lam_grid(model)*s[:,0]-er),np.min(lam_grid(model,True)*s[:,0]-el))))
  accepted.append(rec);record['status']='accepted';record['draw']=rec['draw'];attempts.append(record)
 if len(accepted)!=CONFIG['accepted_draws']:raise RuntimeError('Insufficient accepted draws')
 save(f'draws_{family}.csv',accepted);save(f'attempts_{family}.csv',attempts)
 diagnostics={'family':family,'seed':CONFIG['seed'],'accepted':len(accepted),'attempts':count,'rejections':dict(reasons),'flow_constraint':family!='nested_marginal_only'}
 (OUT/f'diagnostics_{family}.json').write_text(json.dumps(diagnostics,indent=2))
 summary=[]
 for state in STATES:
  x=np.array([r[state] for r in accepted]);summary.append(dict(family=family,state=state,median=float(np.median(x)),lower=float(np.quantile(x,.025)),upper=float(np.quantile(x,.975))))
 return summary,diagnostics

def main():
 rows=c.read_csv(ROOT/'data/pacific_survival_landmarks.csv')
 model=c.fit_survival([r for r in rows if r['role']=='derivation']);s=survival_grid(model)
 a,b=126/476,132/476;r,er,el=response_flows(a,b)
 assert admissibility(model,s,a,b) is None
 occ=np.column_stack([r,s[:,0]-r,s[:,1:]])
 rm=np.trapezoid(occ,G,axis=0)
 save('primary_occupancy.csv',[{'month':t,**{k:float(v) for k,v in zip(STATES,x)},'OS':float(ss[:2].sum()),'PFS':float(ss[0])} for t,x,ss in zip(G,occ,s)])
 save('primary_restricted_times.csv',[dict(state=k,months=float(v)) for k,v in zip(STATES,rm)])
 save('rates.csv',[dict(interval=j+1,**x) for j,x in enumerate(model)])
 fit=[]
 for row in rows:
  ss=c.survival_state(model,float(row['time_months']));p=ss[0] if row['endpoint']=='PFS' else ss[:2].sum()
  fit.append(dict(endpoint=row['endpoint'],month=int(row['time_months']),role='calibration' if row['role']=='derivation' else 'reserved_check',observed=float(row['value']),predicted=float(p),error_pp=float(100*(p-float(row['value'])))))
 save('landmark_checks.csv',fit)
 scenarios=[];response_curves={}
 for name,aa,bb,shape in [('primary',a,b,'primary'),('earliest',a,b,'early'),('scheduled',a,b,'assessment_step'),('onset_5_posthoc',a,b,'onset5'),('all_at_12_posthoc',a,b,'at12'),('linear_DOR_posthoc',a,b,'linear'),('historical_hybrid',.284,.298,'primary'),('all_five_survival_fit_posthoc',a,b,'primary')]:
  if shape=='primary':rr=response_flows(aa,bb)[0]
  elif shape=='onset5':rr=np.convolve(np.diff(onset(G,aa,bb,5),prepend=0),DOR)[:len(G)]
  elif shape=='at12':rr=np.where(G>=12,bb*c.dor_survival(np.maximum(0,G-12)),0)
  elif shape=='linear':rr=np.convolve(np.diff(onset(G,aa,bb),prepend=0),np.interp(G,c.DOR_TIMES,c.DOR_VALUES))[:len(G)]
  else:rr=c.response_occupancy(G,shape,aa,bb)
  ss=survival_grid(five_point_fit(rows)) if name=='all_five_survival_fit_posthoc' else s
  oo=np.column_stack([rr,ss[:,0]-rr,ss[:,1:]]);assert oo.min()>-1e-10
  rrms=np.trapezoid(oo,G,axis=0);response_curves[name]=rr
  scenarios.append(dict(scenario=name,posthoc='posthoc' in name,response=float(rrms[0]),control=float(rrms[1]),post_pfs_event=float(rrms[2]),death=float(rrms[3]),fraction_PFS=float(rrms[0]/(rrms[0]+rrms[1]))))
 save('deterministic_sensitivity.csv',scenarios)
 save('all_five_rates_posthoc.csv',[dict(interval=j+1,**x) for j,x in enumerate(five_point_fit(rows))])
 hazards=[]
 for t in G[1:]:
  rr=continuous_response(t,a,b);ee=continuous_exit(t,a,b);pf=c.survival_state(model,t)[0]
  lam=model[0 if t<12 else 1 if t<24 else 2]['lambda'];cc=pf-rr
  hazards.append(dict(month=float(t),h_response=ee/rr if rr>0 else None,h_control=(lam*pf-ee)/cc,exit_flow_control=lam*pf-ee))
 save('implied_hazards.csv',hazards)
 uncertainty=[];diagnostics=[]
 for family in CONFIG['uncertainty_cases']:
  table,diag=simulate_uncertainty(rows,family);uncertainty+=table;diagnostics.append(diag);print(json.dumps(diag),flush=True)
 save('uncertainty_summary.csv',uncertainty)
 checks={'primary_RM':dict(zip(STATES,map(float,rm))),'primary_fraction_PFS':float(rm[0]/np.trapezoid(s[:,0],G)),
 'reserved_RMSE_pp':{e:float(np.sqrt(np.mean([x['error_pp']**2 for x in fit if x['endpoint']==e and x['role']=='reserved_check']))) for e in ['OS','PFS']},
 'DOR_landmark_trapezoid':float(np.trapezoid(c.DOR_VALUES,c.DOR_TIMES)),'DOR_exponential_integral':dor_area(0,60),
 'primary_continuous_RM_response':float(sum(quad(lambda t:continuous_response(t,a,b),lo,hi,epsabs=1e-10)[0] for lo,hi in zip(range(0,60,2),range(2,62,2)))),
 'diagnostics':diagnostics,'python':sys.version,'platform':platform.platform()}
 (OUT/'summary.json').write_text(json.dumps(checks,indent=2));make_figures(s,occ,fit,hazards,uncertainty,response_curves)
 print(json.dumps(checks['primary_RM']),flush=True)

def make_figures(s,occ,fit,hazards,summary,curves):
 import matplotlib
 matplotlib.use('Agg')
 import matplotlib.pyplot as plt
 plt.rcParams.update({'font.size':10,'axes.spines.top':False,'axes.spines.right':False})
 def finish(fig,name):
  fig.savefig(FIG/(name+'.png'),dpi=220);fig.savefig(FIG/(name+'.pdf'));plt.close(fig)
 fig,axs=plt.subplots(1,2,figsize=(9,4),sharey=True)
 for e,ax in zip(['OS','PFS'],axs):
  ax.plot(G,s[:,:2].sum(axis=1) if e=='OS' else s[:,0],color='#1769aa',label='Model')
  for role,marker,color in [('calibration','o','#222222'),('reserved_check','s','#8629a0')]:
   data=[x for x in fit if x['endpoint']==e and x['role']==role]
   ax.scatter([x['month'] for x in data],[x['observed'] for x in data],marker=marker,color=color,label='Calibration' if role=='calibration' else 'Reserved check')
  ax.axvline(36,ls='--',color='gray',lw=1);ax.set(xlabel='Months from randomization',title=e,xlim=(0,60),ylim=(0,1.02))
 axs[0].set_ylabel('Probability');axs[1].legend(frameon=False,fontsize=8);fig.tight_layout();finish(fig,'figure_1_survival')
 fig,ax=plt.subplots(figsize=(8,5))
 ax.stackplot(G,occ.T,labels=['Documented response','PF without documented response','Alive after PFS event','Death'],colors=['#087e8b','#7fc8a9','#f4a261','#6c757d'])
 ax.set(xlabel='Months from randomization',ylabel='Model-based cohort proportion',xlim=(0,60),ylim=(0,1));ax.legend(loc='upper center',bbox_to_anchor=(.5,-.17),ncol=2,frameon=False,fontsize=9);fig.subplots_adjust(bottom=.27,left=.1,right=.98,top=.96);finish(fig,'figure_2_occupancy')
 fig,axs=plt.subplots(1,2,figsize=(9,4))
 hh=[x for x in hazards if x['h_response'] is not None]
 axs[0].plot([x['month'] for x in hh],[x['h_response'] for x in hh],label='R: implied PFS exit')
 axs[0].plot([x['month'] for x in hh],[x['h_control'] for x in hh],label='C: residual PFS exit')
 axs[0].set(xlabel='Months from randomization',ylabel='Conditional mechanism hazard / month',xlim=(2,60));axs[0].legend(frameon=False,fontsize=8)
 axs[1].plot(G,curves['primary'],label='Primary: onset 2-24 months')
 axs[1].plot(G,curves['onset_5_posthoc'],label='Post hoc: onset from month 5')
 axs[1].plot(G,curves['all_at_12_posthoc'],label='Post hoc: all at month 12')
 axs[1].set(xlabel='Months from randomization',ylabel='Response occupancy',xlim=(0,60));axs[1].legend(frameon=False,fontsize=8)
 fig.tight_layout();finish(fig,'figure_S1_structure')
 fig,ax=plt.subplots(figsize=(8,4))
 names=CONFIG['uncertainty_cases'];short=['Nested Dirichlet + flows','Common quantile + flows','Overlap 100 + flows','Independent ordered + flows','Nested: occupancy only']
 for j,name in enumerate(names):
  row=next(x for x in summary if x['family']==name and x['state']=='response')
  ax.errorbar(row['median'],j,xerr=[[row['median']-row['lower']],[row['upper']-row['median']]],fmt='o',capsize=4)
 ax.set_yticks(range(len(names)),short);ax.invert_yaxis();ax.set_xlabel('Restricted mean documented-response time (months)');fig.tight_layout();finish(fig,'figure_S2_uncertainty')

if __name__=='__main__':main()
```
