## Supplementary material for "Synthetic Longitudinal Cohorts From Aggregate PACIFIC Data: Nonidentifiability and Conditional Uncertainty": COMPLETE_CODE: verify.py

```
"""Independent verification with matrix exponentials and discrete response kernels."""
from pathlib import Path
import csv,json
import numpy as np
from scipy.linalg import expm
ROOT=Path(__file__).resolve().parents[1]
G=np.arange(1201)*.05;KEYS=['response','control','post_pfs_event','death']
S=np.array([1.,.811,.700,.587,.530,.511]);h=-np.diff(np.log(S))/12
idx=np.minimum(np.arange(1201)//240,4);sd=S[idx]*np.exp(-h[idx]*(G-12*idx))
hr=h[idx];hl=h[np.minimum(np.maximum(0,np.arange(1201)-1)//240,4)];hl[0]=0

def read(name):return list(csv.DictReader((ROOT/'results'/name).open()))

def check_family(name):
 rows=read('draws_'+name+'.csv');assert len(rows)==3000
 worst_matrix=0.;worst_area=0.;bad_flow=0;worst_negative=0.;worst_sum=0
 for row in rows:
  a,b=float(row['orr_initial_ITT']),float(row['orr_mature_ITT'])
  F=np.interp(G,[0,2,12,24,60],[0,0,a,b,b]);inc=np.diff(F,prepend=0)
  r=np.convolve(inc,sd)[:1201];er=np.convolve(inc,sd*hr)[:1201];el=np.convolve(inc,sd*hl)[:1201]
  ss=np.tile([1.,0,0],(1201,1));incoming=np.array([1.,0,0]);lams=[]
  for i,(start,end) in enumerate([(0,12),(12,24),(24,60)],1):
   lam=float(row[f'lambda_{i}']);mu=float(row[f'mu_{i}']);lams.append(lam)
   assert min(lam,mu)>=0 and np.isfinite(lam+mu)
   dt=np.clip(G-start,0,end-start);ef=np.exp(-lam*dt);em=np.exp(-mu*dt)
   pf=ss[:,0]*ef
   pp=ss[:,1]*em+ss[:,0]*lam*(ef-em)/(mu-lam) if abs(mu-lam)>1e-10 else (ss[:,1]+ss[:,0]*lam*dt)*em
   ss=np.column_stack([pf,pp,1-pf-pp])
   Q=np.array([[-lam,lam,0],[0,-mu,mu],[0,0,0.]])
   mat=expm(Q*12);assert mat.min()>-1e-12 and max(abs(mat.sum(axis=1)-1))<1e-12
   incoming=incoming@mat
   worst_matrix=max(worst_matrix,float(max(abs(incoming-ss[int((start+12)/.05)]))))
   assert abs(incoming[0]-float(row[f'PFS_{start+12}']))<1e-10
   assert abs(incoming[:2].sum()-float(row[f'OS_{start+12}']))<1e-10
  occ=np.column_stack([r,ss[:,0]-r,ss[:,1:]])
  assert occ.min()>-1e-10
  worst_negative=min(worst_negative,float(occ.min()));worst_sum=max(worst_sum,float(np.max(abs(occ.sum(axis=1)-1))))
  area=np.trapezoid(occ,G,axis=0);worst_area=max(worst_area,float(np.max(abs(area-[float(row[k]) for k in KEYS]))))
  lr=np.array(lams)[np.where(G<12,0,np.where(G<24,1,2))]
  ll=np.array(lams)[np.where(G<=12,0,np.where(G<=24,1,2))]
  fails=min(np.min(lr*ss[:,0]-er),np.min(ll*ss[:,0]-el))<-1e-10
  bad_flow+=int(fails)
  if name!='nested_marginal_only':assert not fails
 assert worst_matrix<1e-8 and worst_area<1e-8 and worst_sum<1e-10
 return dict(family=name,verified=len(rows),flow_incompatible=bad_flow,max_matrix_error=worst_matrix,max_area_error=worst_area,min_occupancy=worst_negative,max_state_sum_error=worst_sum)

if __name__=='__main__':
 families=json.loads((ROOT/'configs/analysis.json').read_text())['uncertainty_cases']
 results=[check_family(n) for n in families]
 (ROOT/'reports/verification.json').write_text(json.dumps(results,indent=2));print(json.dumps(results,indent=2))
```
