## Supplementary material for "Synthetic Longitudinal Cohorts From Aggregate PACIFIC Data: Nonidentifiability and Conditional Uncertainty": COMPLETE_CODE: test_model.py

```
import sys,unittest,json,csv
from pathlib import Path
import numpy as np
from scipy.linalg import expm
ROOT=Path(__file__).resolve().parents[1];sys.path.insert(0,str(ROOT/'src'))
import core as c
import run_analysis as m
class ModelTests(unittest.TestCase):
 @classmethod
 def setUpClass(cls):
  cls.rows=c.read_csv(ROOT/'data/pacific_survival_landmarks.csv')
  cls.model=c.fit_survival([r for r in cls.rows if r['role']=='derivation'])
 def test_exact_primary_denominator(self):
  f=m.onset(m.G,126/476,132/476)
  self.assertAlmostEqual(f[240],126/476,places=14);self.assertAlmostEqual(f[480],132/476,places=14)
 def test_frozen_inputs_match_executable_specification(self):
  rows=c.read_csv(ROOT/'data/pacific_response_landmarks.csv')
  dor=[r for r in rows if r['measure']=='DOR_survival']
  np.testing.assert_array_equal([float(r['time_months']) for r in dor],c.DOR_TIMES)
  np.testing.assert_array_equal([float(r['value']) for r in dor],c.DOR_VALUES)
  for measure,key in [('initial_ORR','response_initial_n'),('mature_ORR','response_mature_n')]:
   row=next(r for r in rows if r['measure']==measure)
   self.assertEqual(int(row['numerator']),m.CONFIG[key])
   self.assertEqual(int(row['denominator']),m.CONFIG['measurable_n'])
   self.assertEqual(row['time_months'],'')
  self.assertEqual(m.CONFIG['randomized_n'],476)
  self.assertEqual(m.CONFIG['response_onset_knots_months'],[2,12,24])
  self.assertEqual(m.CONFIG['calibration_months'],[12,24,36])
  self.assertEqual(m.CONFIG['reserved_check_months'],[48,60])
  self.assertAlmostEqual(m.G[-1],m.CONFIG['horizon_months'])
  self.assertAlmostEqual(m.G[1],m.CONFIG['step_months'])
 def test_six_calibration_points(self):
  for r in self.rows:
   if r['role']=='derivation':
    s=c.survival_state(self.model,float(r['time_months']));v=s[0] if r['endpoint']=='PFS' else s[:2].sum()
    self.assertAlmostEqual(v,float(r['value']),places=10)
 def test_reserved_landmarks_do_not_enter_fit(self):
  changed=[dict(r,value=.01) if r['role']=='validation' else r for r in self.rows]
  self.assertEqual(self.model,c.fit_survival([r for r in changed if r['role']=='derivation']))
 def test_matrix_closed_and_equal_rate_limit(self):
  for lam,mu in [(.03,.03),(.04876584,.07859084),(.01,.06)]:
   Q=np.array([[-lam,lam,0],[0,-mu,mu],[0,0,0.]])
   for dt in [.05,12,36]:np.testing.assert_allclose(c.propagate(np.array([1.,0,0]),lam,mu,dt),expm(Q*dt)[0],atol=1e-12,rtol=0)
 def test_dor_landmarks(self):np.testing.assert_allclose(c.dor_survival(c.DOR_TIMES),c.DOR_VALUES,atol=1e-12)
 def test_primary_areas_and_state_sum(self):
  s=m.survival_grid(self.model);r=m.response_flows(126/476,132/476)[0]
  occ=np.column_stack([r,s[:,0]-r,s[:,1:]])
  self.assertGreaterEqual(occ.min(),-1e-12);np.testing.assert_allclose(occ.sum(axis=1),1,atol=1e-12)
  self.assertAlmostEqual(float(np.trapezoid(occ.sum(axis=1),m.G)),60,places=10)
  self.assertAlmostEqual(float(np.trapezoid(r,m.G)),10.160894153419678,places=10)
 def test_infeasible_root_rejected(self):
  for value in [.4,1.1,np.nan]:
   with self.assertRaises(c.InfeasibleModelError):c.solve_mu(np.array([1.,0,0]),.01,12,value)
 def test_flow_condition_catches_pointwise_valid_draw(self):
  rows=c.read_csv(ROOT/'results/draws_nested_marginal_only.csv')
  r=next(r for r in rows if float(r['minimum_exit_flow']) < -1e-8)
  model=[dict(start=a,end=b,**{'lambda':float(r[f'lambda_{j}']),'mu':float(r[f'mu_{j}'])}) for j,(a,b) in enumerate([(0,12),(12,24),(24,None)],1)]
  s=m.survival_grid(model);a,b=float(r['orr_initial_ITT']),float(r['orr_mature_ITT'])
  self.assertIsNone(m.admissibility(model,s,a,b,False));self.assertEqual(m.admissibility(model,s,a,b,True),'incompatible_PFS_exit_flow')
 def test_left_and_right_duration_hazard_limits(self):
  self.assertEqual(m.HL[0],0);self.assertEqual(m.HL[240],c.DOR_HAZARDS[0]);self.assertEqual(m.HR[240],c.DOR_HAZARDS[1])
 def test_independent_verification_all_families(self):
  checks=json.loads((ROOT/'reports/verification.json').read_text())
  self.assertEqual(sum(r['verified'] for r in checks),15000)
  for r in checks:
   if r['family']!='nested_marginal_only':self.assertEqual(r['flow_incompatible'],0)
 def test_attempts_accounted_for(self):
  for name in m.CONFIG['uncertainty_cases']:
   d=json.loads((ROOT/f'results/diagnostics_{name}.json').read_text())
   self.assertEqual(d['accepted'],3000);self.assertEqual(d['attempts'],3000+sum(d['rejections'].values()))
 def test_all_five_fit_keeps_response_but_changes_other_states(self):
  rows=c.read_csv(ROOT/'results/deterministic_sensitivity.csv');p=next(x for x in rows if x['scenario']=='primary');f=next(x for x in rows if x['scenario']=='all_five_survival_fit_posthoc')
  self.assertEqual(p['response'],f['response']);self.assertNotEqual(p['control'],f['control'])
if __name__=='__main__':unittest.main()
```
