## Supplementary material for "Synthetic Longitudinal Cohorts From Aggregate PACIFIC Data: Nonidentifiability and Conditional Uncertainty": COMPLETE_CODE: DATA_DICTIONARY.md

# Diccionario de la fase 2

Todos los tiempos están en meses desde aleatorización. Los campos son resultados simulados del modelo contable, no datos de pacientes del ensayo.

| Campo | Definición |
|---|---|
| patient_id | Identificador virtual único entre réplicas |
| replicate_id | Réplica independiente, 1–1000 |
| scenario_id, run_id | Especificación y ejecución |
| synthetic | Siempre True |
| seed_stream_id | Spawn key de SeedSequence; semilla maestra en configuración |
| t_pfs_event_latent | Primer evento PF→P dentro de los 60 meses; vacío si posterior y no generado |
| t_P_entry_model | Entrada contable a P; coincide con el anterior |
| t_death_latent | Evento P→D simulado dentro de los 60 meses; vacío si posterior y no generado |
| t_progression_latent | Vacío: la progresión clínica no está identificada |
| pfs_event_type | bookkeeping_failure o not_observed_by_horizon |
| pfs_latent_status, death_latent_status | generated_within_horizon o beyond_horizon_not_generated |
| t_censor_pfs, t_censor_os | 60; censura administrativa técnica |
| pfs_time_observed, os_time_observed | Mínimo entre evento y horizonte |
| pfs_event_observed, death_event_observed | Indicadores explícitos 0/1 |
| PF_months, P_accounting_months, death_occupancy_months | Ocupaciones individuales restringidas; suman 60 |

Los valores vacíos no son ceros. El tiempo observado igual a 60 no implica evento. La muerte es absorbente. No hay una variable de respuesta, elegibilidad medible ni censura DOR en esta fase. No se debe interpretar el tiempo en P como supervivencia clínica condicional posprogresión.

Los intervalos de la primera cohorte usan start/stop y estados PF, P_accounting y D, sin intervalos de longitud cero. La última ocupación termina en 60.

`cohort_distribution.csv` distingue variación entre cohortes (cohort_SD y percentiles), error Monte Carlo de su media (mean_MC_SE), y RMSE frente al modelo. Ninguna de estas medidas es incertidumbre de parámetros clínicos. `large_n_checks.csv` compara directamente el generador con el modelo; `comparison_with_published.csv` separa discrepancias del modelo con datos publicados.
