## Supplementary material for "Synthetic Longitudinal Cohorts From Aggregate PACIFIC Data: Nonidentifiability and Conditional Uncertainty": COMPLETE_CODE: PHASE3_HANDOFF.md

# Entrada a fase 3

La fase 2 verifica el componente PF/P/D con parámetros fijos. No proporciona todavía una cohorte conjunta de respuesta y supervivencia. Mantener el preprint cerrado como referencia independiente.

1. Adoptar 126/476 y 132/476 como masas de respuesta documentada; anclajes 2/12/24 y DOR fija son supuestos. Preservar el 443/33 de elegibilidad sin asignar automáticamente OS/PFS iguales por subgrupo.
2. Para el mecanismo sin retorno de respuesta, comprobar f, R, E_R, C, C_M y G_C en extremos y nudos de todo el soporte. Las comprobaciones de ocupación no sustituyen la de flujos. La incertidumbre del preprint ya mostró selección considerable por este mecanismo.
3. Implementar un mecanismo con edad de respuesta y un mecanismo alternativo de acoplamiento restringido, documentando cómo conservan las marginales o qué restricciones resultan inviables. No reutilizar P como progresión clínica observada.
4. Separar simulación de 476 individuos, incertidumbre de parámetros y elección estructural. Validar orígenes temporales, elegibilidad, eventos, censura y áreas. Comparar mecanismos sin atribuirles identificación clínica.

La arquitectura previa está en `../docs/SYNTHETIC_ARCHITECTURE.md`; su cabecera describe el estado de diseño anterior al cierre de esta fase. Este archivo y el informe de fase 2 actualizan el estado de ejecución sin reescribir ese registro histórico.
