## Supplementary material for "Synthetic Longitudinal Cohorts From Aggregate PACIFIC Data: Nonidentifiability and Conditional Uncertainty": COMPLETE_CODE: README.md

# MARKOV–PACIFIC — cohortes sintéticas

Primera implementación de la extensión: **fase 2, motor de supervivencia contable**, ejecutada el 14 de diciembre de 2026. Ver `reports/phase2_fixed/REPORT_ES.md`.

## Ejecutar

Python 3.12.16; dependencias científicas congeladas en `requirements-lock.txt`. Desde esta carpeta:

```sh
python -m venv .venv
.venv/bin/python -m pip install -r requirements-lock.txt
.venv/bin/python src/run_phase2.py
.venv/bin/python -m unittest discover -s tests -v
```

La ejecución regenera los resultados de `phase2_fixed`. Los tests que comprueban exportaciones utilizan los resultados que se suministran o se generan previamente. Las entradas copiadas tienen hashes en `data/PROVENANCE.json`. Las rutas de procedencia registran la entrega original, pero el código se ejecuta con las copias locales.

Se comprueba un millón de individuos contra solución analítica y 1.000 cohortes independientes de 476 contra sus marginales. Se exportan 476.000 registros etiquetados `synthetic=True`. Se usa NumPy Generator PCG64, con SeedSequence y semillas hijas separadas para convergencia y cada réplica. La primera réplica es el ejemplo, sin selección por ajuste.

**Contrato:** PF/P/D es un proceso contable del basal. El simulador no genera respuesta, progresión clínica, covariables, tratamientos ni gemelos digitales. La variación entre cohortes corresponde a pacientes virtuales con parámetros fijos; no representa la incertidumbre completa del trabajo. Se conserva la subestimación basal de PFS a 60 meses. La censura es administrativa y los eventos posteriores al horizonte no se generan.

`src/survival_engine.py` implementa hazard integrado e integrales matriciales; `src/run_phase2.py`, ejecución, exportación y comprobaciones Monte Carlo. `tests/` contiene 11 pruebas. `configs/` contiene tamaños, semilla, tiempos, nivel familiar de comprobación y decisiones del escenario. `DATA_DICTIONARY.md` define los campos y sus límites.

La fase 3 de respuesta conjunta y las fases de incertidumbre estructural siguen pendientes. Los originales, el preprint revisado y el paquete preparado para medRxiv se preservan. El manifiesto de integridad está en `SHA256SUMS.csv`.
