## Supplementary material for "Synthetic Longitudinal Cohorts From Aggregate PACIFIC Data: Nonidentifiability and Conditional Uncertainty": COMPLETE_CODE: REPORT_ES.md

# Fase 2 — simulación individual del componente contable de supervivencia

14 de diciembre de 2026. **Fase 2 implementada y ejecutada.** Parámetros fijos del preprint revisado; todavía sin respuesta ni progresión clínica separada.

## Qué se ha comprobado

Se simuló un proceso PF→P→D por inversión del hazard integrado. Cada reloj conserva su presupuesto de hazard al cruzar meses 12 y 24; el reloj P→D utiliza el tiempo calendario de entrada a P. Un millón de individuos verifican convergencia frente a la solución matricial; 1.000 réplicas independientes de N=476 cuantifican variación entre cohortes. Las áreas de referencia se integran exactamente con una matriz aumentada.

Los 23 controles del experimento de N=1.000.000 y los 23 controles de la media de las cohortes pasan con el diseño Monte Carlo fijado antes de ejecutar. La semilla es 20261214. No se repitió seleccionando una semilla favorable. Los controles de proporciones de N grande usan límites binomiales con Bonferroni; los de áreas y medias de réplicas usan aproximación normal y corrección por 23 comparaciones. El nivel familiar de referencia es 0,001 por experimento. No son intervalos de incertidumbre de parámetros.

La mayor discrepancia estandarizada fue 2.017 errores estándar en N grande y 1.477 para las medias de réplicas. Las 476.000 filas exportadas se leyeron de nuevo y cumplieron invariantes de identificadores, orden de eventos, censura y suma de tiempos. Los 11 tests del motor pasan.

## Resultados con parámetros fijos

| Magnitud | Modelo analítico | Media de 1.000 cohortes | P2,5–P97,5 entre cohortes |
|---|---:|---:|---:|
| OS a 60 meses (%) | 42.52 | 42.54 | 37.82–46.85 |
| PFS a 60 meses (%) | 30.90 | 30.96 | 26.89–34.87 |
| Tiempo PF (meses) | 28.6066 | 28.6172 | 26.4648–30.6756 |
| Tiempo en P contable (meses) | 10.7073 | 10.7039 | 9.5121–11.9201 |
| Ocupación de muerte (meses) | 20.6861 | 20.6789 | 18.8090–22.6724 |

Los percentiles de la última columna describen variación por muestreo de pacientes virtuales con parámetros fijos. No son IC para PACIFIC ni los rangos de plausibilidad del preprint. Las áreas analíticas exactas difieren en menos de 0,00001 meses de las áreas trapezoidales de la versión revisada; se trata de integración numérica.

La PFS analítica a 60 meses continúa en 30,8991%, frente al 33,1% publicado. El error de −2,2009 puntos porcentuales pertenece al basal y se conserva. `comparison_with_published.csv` separa ese error de la diferencia simulación–modelo. No se han utilizado los puntos de 48/60 meses para recalibrar.

## Interpretación y límites

- **Publicado:** N=476, landmarks e intervalos OS/PFS; se conservan fuente y denominadores.
- **Identificable bajo restricciones:** λ y μ dentro de la topología y segmentación elegidas.
- **Supuesto:** topología sin PF→D directa, hazards constantes por tramos, tasa final constante hasta 60, individuos independientes a parámetros fijos y censura administrativa a 60.
- **Simulado:** tiempos, estados, conteos y variación entre las cohortes. No son pacientes reales recuperados.

P es un estado contable; los eventos de salida de PF se etiquetan `bookkeeping_failure`. `t_progression_latent` queda vacío y no se deduce mortalidad clínica posprogresión. No se ha asignado respuesta ni enfermedad medible, evitando imponer de forma inadvertida una supervivencia igual entre subgrupos. La elegibilidad 443/33 se incorporará en el acoplamiento de respuesta con un supuesto explícito.

Los eventos posteriores a 60 no se generan. Un campo latente vacío con estado `beyond_horizon_not_generated` indica censura administrativa, no ausencia biológica de evento. No se fabrican muertes en el mes 60. La proporción superviviente coincide con KM bajo esta censura exclusivamente administrativa; no se emula la censura heterogénea del ensayo.

## Archivos y reproducción

`outputs/phase2_fixed/example_cohort_476.csv` contiene la primera réplica, elegida antes de valorar su concordancia; `example_intervals.csv` contiene sus intervalos. `all_cohorts_patients.csv.gz` reúne las 1.000 réplicas. `cohort_metrics.csv`, `cohort_distribution.csv`, `large_n_checks.csv` y `comparison_with_published.csv` documentan el contraste numérico. `seed_streams.json` guarda las semillas hijas.

![Supervivencia simulada y referencias](cohort_survival.png)

Las cajas muestran P25–P75 y mediana; los bigotes, P2,5–P97,5 de las 1.000 réplicas. No se muestran valores extremos. Rombo: modelo analítico. Cruz: landmark publicado. No confundir la dispersión de cohortes con incertidumbre paramétrica.

## Siguiente fase: respuesta conjunta

La fase 3 debe comparar al menos dos mecanismos de acoplamiento factibles. El candidato con edad de respuesta necesita verificar C, C_M y flujo residual no negativos en todo el soporte y mantener la elegibilidad 443/33. El candidato de transporte restringido debe preservar marginales y documentar residuales e inviabilidad; no puede truncar duraciones para forzar concordancia. Ambos deben distinguir tiempo de respuesta, duración desde respuesta y origen desde aleatorización. Solo después se estudiará incertidumbre paramétrica y estructural.

La entrega de medRxiv permanece intacta. Esta fase es una extensión computacional separada; no se ha incorporado al preprint ni publicado.
