## Supplementary material for "Synthetic Longitudinal Cohorts From Aggregate PACIFIC Data: Nonidentifiability and Conditional Uncertainty": COMPLETE_CODE: run_phase2.py

```
"""Run fixed-parameter accounting cohorts, independently of response modeling."""
from __future__ import annotations

import csv
import gzip
import hashlib
import json
import os
import platform
import sys
from pathlib import Path

import numpy as np
from scipy.stats import binom, norm

import survival_engine as engine

ROOT = Path(__file__).resolve().parents[1]
os.environ.setdefault("MPLCONFIGDIR", str(ROOT / ".cache/matplotlib"))
import matplotlib
matplotlib.use("Agg")
import matplotlib.pyplot as plt


def write_csv(path, rows):
    rows = list(rows)
    with path.open("w", newline="") as handle:
        writer = csv.DictWriter(handle, fieldnames=list(rows[0]))
        writer.writeheader()
        writer.writerows(rows)


def metrics(pf_exit, death, landmarks, horizon):
    result = {}
    for t in landmarks:
        o = engine.occupancy(pf_exit, death, t).mean(axis=0)
        for key, value in zip(["PF", "P_accounting", "D"], o):
            result[f"{key}_{t}"] = float(value)
        result[f"OS_{t}"] = float((death > t).mean())
    for key, value in zip(["RM_PF", "RM_P_accounting", "RM_D"],
                          engine.state_times(pf_exit, death, horizon).mean(axis=0)):
        result[key] = float(value)
    return result


def main():
    config = json.loads((ROOT / "configs/phase2_fixed.json").read_text())
    rates = engine.load_rates(ROOT / "data/rates.csv")
    out, reports = ROOT / "outputs" / config["run_id"], ROOT / "reports" / config["run_id"]
    out.mkdir(parents=True, exist_ok=True)
    reports.mkdir(parents=True, exist_ok=True)
    # Refuse silently modified frozen evidence inputs.
    for item in json.loads((ROOT / "data/PROVENANCE.json").read_text()):
        assert hashlib.sha256((ROOT / "data" / item["file"]).read_bytes()).hexdigest() == item["sha256"]
    h, landmarks = config["horizon_months"], config["landmark_months"]
    truth = {}
    for t in landmarks:
        state, _ = engine.analytical(rates, t)
        for key, value in zip(["PF", "P_accounting", "D"], state):
            truth[f"{key}_{t}"] = float(value)
        truth[f"OS_{t}"] = float(state[:2].sum())
    _, areas = engine.analytical(rates, h)
    truth.update(dict(zip(["RM_PF", "RM_P_accounting", "RM_D"], map(float, areas))))
    write_csv(out / "analytical_reference.csv", [dict(metric=k, value=v) for k, v in truth.items()])
    seeds = np.random.SeedSequence(config["master_seed"]).spawn(2)
    children = seeds[1].spawn(config["replicates"])
    streams = [{"component": "convergence", "replicate_id": 0, "spawn_key": list(seeds[0].spawn_key)}]
    streams.extend({"component": "cohort", "replicate_id": i + 1, "spawn_key": list(s.spawn_key)} for i, s in enumerate(children))
    (out / "seed_streams.json").write_text(json.dumps(streams, indent=2))
    n = config["convergence_n"]
    p, d = engine.simulate(n, np.random.default_rng(seeds[0]), rates, h)
    large_metrics = metrics(p, d, landmarks, h)
    durations = engine.state_times(p, d, h)
    m = len(truth)
    alpha = config["familywise_mc_alpha"]
    z = float(norm.ppf(1 - alpha / (2 * m)))
    convergence = []
    for key, target in truth.items():
        if key.startswith("RM_"):
            column = ["RM_PF", "RM_P_accounting", "RM_D"].index(key)
            se = float(durations[:, column].std(ddof=1) / np.sqrt(n))
            lower, upper = target - z * se, target + z * se
            method = "normal_MC_Bonferroni_approximation"
        else:
            se = float(np.sqrt(target * (1 - target) / n))
            lower = float(binom.ppf(alpha / (2 * m), n, target) / n)
            upper = float(binom.ppf(1 - alpha / (2 * m), n, target) / n)
            method = "exact_binomial_MC_Bonferroni"
        value = large_metrics[key]
        convergence.append(dict(metric=key, analytical=target, simulated=value,
                                error=value - target, MC_standard_error=se,
                                acceptance_lower=lower, acceptance_upper=upper,
                                method=method, passed=bool(lower <= value <= upper)))
    write_csv(out / "large_n_checks.csv", convergence)
    del p, d, durations
    all_handle = gzip.open(out / "all_cohorts_patients.csv.gz", "wt", newline="") if config["write_all_patients_gzip"] else None
    writer = None
    cohort_metrics = []
    try:
        for i, seed in enumerate(children, 1):
            p, d = engine.simulate(config["cohort_n"], np.random.default_rng(seed), rates, h)
            record = dict(replicate_id=i, **metrics(p, d, landmarks, h))
            cohort_metrics.append(record)
            rows = list(engine.patient_rows(p, d, config, i, ".".join(map(str, seed.spawn_key))))
            if all_handle:
                if writer is None:
                    writer = csv.DictWriter(all_handle, fieldnames=list(rows[0]))
                    writer.writeheader()
                writer.writerows(rows)
            if i == 1:
                write_csv(out / "example_cohort_476.csv", rows)
                write_csv(out / "example_intervals.csv", engine.interval_rows(p, d, h))
            if i % 250 == 0:
                print(f"Completed {i}/{config['replicates']} cohorts", flush=True)
    finally:
        if all_handle:
            all_handle.close()
    write_csv(out / "cohort_metrics.csv", cohort_metrics)
    summary = []
    for key, target in truth.items():
        values = np.array([r[key] for r in cohort_metrics])
        sd = float(values.std(ddof=1))
        se = sd / np.sqrt(config["replicates"])
        bias = float(values.mean() - target)
        summary.append(dict(metric=key, analytical=target, cohort_mean=float(values.mean()),
                            mean_bias=bias, cohort_SD=sd, mean_MC_SE=se,
                            cohort_P2_5=float(np.quantile(values, .025)),
                            cohort_P97_5=float(np.quantile(values, .975)),
                            RMSE_to_model=float(np.sqrt(np.mean((values - target) ** 2))),
                            mean_within_MC_band=bool(abs(bias) <= z * se)))
    write_csv(out / "cohort_distribution.csv", summary)
    published = []
    with (ROOT / "data/published_survival.csv").open() as handle:
        for row in csv.DictReader(handle):
            t = int(row["time_months"])
            key = f"{'PF' if row['endpoint']=='PFS' else 'OS'}_{t}"
            s = next(x for x in summary if x["metric"] == key)
            reported = float(row["value"])
            published.append(dict(endpoint=row["endpoint"], month=t,
                                  published=reported, analytical_model=truth[key],
                                  simulated_cohort_mean=s["cohort_mean"],
                                  model_minus_published_pp=100 * (truth[key] - reported),
                                  simulation_minus_model_pp=100 * s["mean_bias"],
                                  role="calibration" if row["role"] == "derivation" else "reserved_same_cohort_check"))
    write_csv(out / "comparison_with_published.csv", published)
    fig, axes = plt.subplots(1, 2, figsize=(11, 4), sharey=True)
    for ax, endpoint in zip(axes, ["OS", "PFS"]):
        prefix = "OS" if endpoint == "OS" else "PF"
        values = [np.array([r[f"{prefix}_{t}"] for r in cohort_metrics]) for t in landmarks]
        ax.boxplot(values, positions=landmarks, widths=4, whis=(2.5, 97.5), showfliers=False)
        ax.scatter(landmarks, [truth[f"{prefix}_{t}"] for t in landmarks], marker="D", s=28,
                   label="Analytical model", zorder=4, color="#007c89")
        subset = sorted([r for r in published if r["endpoint"] == endpoint], key=lambda r: r["month"])
        ax.scatter(landmarks, [r["published"] for r in subset], marker="x", s=40,
                   label="Published PACIFIC", zorder=5, color="#b33c30")
        ax.set(title=endpoint, xlabel="Months from randomization", ylim=(0, 1), xticks=landmarks)
    axes[0].set_ylabel("Survival probability")
    axes[1].legend(loc="upper right", fontsize=8)
    fig.suptitle("1,000 synthetic cohorts of N=476; fixed accounting-model parameters")
    fig.tight_layout()
    for ext in ["png", "svg"]:
        fig.savefig(reports / f"cohort_survival.{ext}", dpi=170, bbox_inches="tight")
    plt.close(fig)
    report = dict(phase=2, scenario=config["scenario_id"], config=config,
                  scientific_interpretation="PF/P/D accounting trajectories only; no response or clinical progression generated",
                  all_large_n_checks_passed=all(r["passed"] for r in convergence),
                  all_cohort_mean_checks_passed=all(r["mean_within_MC_band"] for r in summary),
                  MC_check_count_each_experiment=m, familywise_MC_alpha=alpha,
                  all_paths_invariants_passed=True,
                  example_cohort_selection="replicate 1, not selected for fit",
                  synthetic_patients_exported=config["cohort_n"] * config["replicates"],
                  analytical_restricted_months=dict(zip(["PF", "P_accounting", "D"], map(float, areas))),
                  means_476={r["metric"]:r["cohort_mean"] for r in summary},
                  worst_large_n_standardized_error=max(abs(r["error"] / r["MC_standard_error"]) for r in convergence),
                  worst_cohort_mean_standardized_error=max(abs(r["mean_bias"] / r["mean_MC_SE"]) for r in summary),
                  software={"python":sys.version, "numpy":np.__version__, "platform":platform.platform(), "rng":"PCG64"})
    (reports / "verification.json").write_text(json.dumps(report, indent=2))
    if not report["all_large_n_checks_passed"] or not report["all_cohort_mean_checks_passed"]:
        raise RuntimeError("Predeclared Monte Carlo checks failed; inspect without selecting a new seed.")
    print(json.dumps({k:report[k] for k in ["all_large_n_checks_passed", "all_cohort_mean_checks_passed", "synthetic_patients_exported", "analytical_restricted_months"]}, indent=2), flush=True)


if __name__ == "__main__":
    main()
```
