## Supplementary material for "Synthetic Longitudinal Cohorts From Aggregate PACIFIC Data: Nonidentifiability and Conditional Uncertainty": COMPLETE_CODE: test_survival_engine.py

```
import csv
import json
import math
import sys
import unittest
from pathlib import Path

import numpy as np
from scipy.integrate import quad

ROOT = Path(__file__).resolve().parents[1]
sys.path.insert(0, str(ROOT / "src"))
import survival_engine as e


class SurvivalEngineTests(unittest.TestCase):
    @classmethod
    def setUpClass(cls):
        cls.rates = e.load_rates(ROOT / "data/rates.csv")

    def test_consumes_remaining_hazard_across_calendar_knots(self):
        rates = [{"start":0., "end":12., "lambda":.1, "mu":.2},
                 {"start":12., "end":math.inf, "lambda":.01, "mu":.02}]
        result = e.event_times([0., 10., 12.], [1.3, .3, .1], rates, "lambda", 60)
        np.testing.assert_allclose(result, [22., 22., 22.], atol=1e-12)

    def test_death_clock_uses_calendar_time_after_P_entry(self):
        rates = [{"start":0., "end":12., "lambda":.1, "mu":.2},
                 {"start":12., "end":math.inf, "lambda":.01, "mu":.02}]
        # Entering P at month 11 consumes .2 by month 12, then .1/.02.
        result = e.event_times([11.], [.3], rates, "mu", 60)
        self.assertAlmostEqual(result[0], 17., places=12)

    def test_zero_rate_intervals_and_no_entry(self):
        rates = [{"start":0., "end":12., "lambda":0., "mu":0.},
                 {"start":12., "end":math.inf, "lambda":.1, "mu":0.}]
        out = e.event_times([0., math.inf], [.5, .5], rates, "lambda", 60)
        self.assertEqual(out[0], 17.)
        self.assertTrue(math.isinf(out[1]))
        self.assertTrue(math.isinf(e.event_times([0.], [.1], rates, "mu", 60)[0]))

    def test_horizon_is_censoring_not_a_fabricated_event(self):
        out = e.event_times([0.], [100.], self.rates, "lambda", 60)
        self.assertTrue(math.isinf(out[0]))
        rows = list(e.patient_rows(out, out, {"horizon_months":60,"scenario_id":"x","run_id":"y"}, 1, "1.0"))
        row = rows[0]
        self.assertIsNone(row["t_pfs_event_latent"])
        self.assertEqual(row["pfs_time_observed"], 60)
        self.assertEqual(row["pfs_event_observed"], 0)
        self.assertIsNone(row["t_progression_latent"])

    def test_equal_rate_closed_form_and_exact_integrals(self):
        rates = [{"start":0.,"end":math.inf,"lambda":.03,"mu":.03}]
        t = 20.
        state, areas = e.analytical(rates, t)
        f = np.exp(-.03*t)
        np.testing.assert_allclose(state, [f,.03*t*f,1-f-.03*t*f], atol=1e-13)
        for column in range(3):
            expected = quad(lambda x:e.analytical(rates,x)[0][column],0,t)[0]
            self.assertAlmostEqual(areas[column], expected, places=11)

    def test_exact_published_calibration_and_reserved_discrepancy(self):
        for t, os, pfs in [(12,.831,.557),(24,.663,.450),(36,.567,.397)]:
            state, areas = e.analytical(self.rates,t)
            self.assertAlmostEqual(state[0], pfs, places=11)
            self.assertAlmostEqual(state[:2].sum(), os, places=11)
            self.assertAlmostEqual(areas.sum(), t, places=11)
        # Last calibrated PFS ratio (.397/.450) is extrapolated for two more 12-month intervals.
        self.assertAlmostEqual(e.analytical(self.rates,60)[0][0], .397*(.397/.450)**2, places=12)
        self.assertGreater(.331-e.analytical(self.rates,60)[0][0],.02)

    def test_interval_partition_and_death_absorbing(self):
        p = np.array([4., math.inf, 9.])
        d = np.array([10., math.inf, math.inf])
        durations = e.state_times(p,d,60)
        np.testing.assert_array_equal(durations,[[4.,6.,50.],[60.,0.,0.],[9.,51.,0.]])
        np.testing.assert_array_equal(e.occupancy(p,d,10),[[False,False,True],[True,False,False],[False,True,False]])
        intervals = list(e.interval_rows(p,d,60))
        for patient in set(r["patient_id"] for r in intervals):
            rows = [r for r in intervals if r["patient_id"]==patient]
            self.assertEqual(rows[0]["start"],0)
            self.assertEqual(rows[-1]["stop"],60)
            for a,b in zip(rows,rows[1:]):self.assertEqual(a["stop"],b["start"])

    def test_invalid_rates_paths_and_budgets_are_rejected(self):
        bad = [dict(r) for r in self.rates];bad[1]["start"] = 13
        with self.assertRaises(ValueError):e.validate_rates(bad)
        with self.assertRaises(ValueError):e.event_times([0.],[-1.],self.rates,"mu",60)
        with self.assertRaises(ValueError):e.validate_paths(np.array([10.]),np.array([9.]),60)

    def test_reproducibility_and_independent_child_streams(self):
        for a,b in zip(e.simulate(476,np.random.default_rng(42),self.rates),
                       e.simulate(476,np.random.default_rng(42),self.rates)):
            np.testing.assert_array_equal(a,b)
        streams=np.random.SeedSequence(42).spawn(2)
        a=e.simulate(476,np.random.default_rng(streams[0]),self.rates)[0]
        b=e.simulate(476,np.random.default_rng(streams[1]),self.rates)[0]
        self.assertFalse(np.array_equal(a,b))

    def test_predeclared_monte_carlo_checks_and_replication_size(self):
        report=json.loads((ROOT/'reports/phase2_fixed/verification.json').read_text())
        self.assertTrue(report['all_large_n_checks_passed'])
        self.assertTrue(report['all_cohort_mean_checks_passed'])
        self.assertEqual(report['synthetic_patients_exported'],476000)
        with (ROOT/'outputs/phase2_fixed/cohort_metrics.csv').open() as f:
            self.assertEqual(len(list(csv.DictReader(f))),1000)

    def test_exported_cohort_is_explicitly_synthetic_and_not_clinical_progression(self):
        with (ROOT/'outputs/phase2_fixed/example_cohort_476.csv').open() as f:
            rows=list(csv.DictReader(f))
        self.assertEqual(len(rows),476)
        self.assertEqual(len(set(r['patient_id'] for r in rows)),476)
        for r in rows:
            self.assertEqual(r['synthetic'],'True')
            self.assertEqual(r['t_progression_latent'],'')
            self.assertNotIn('response_observed',r)
            if r['pfs_event_observed']=='1':self.assertEqual(r['pfs_event_type'],'bookkeeping_failure')
            self.assertAlmostEqual(sum(float(r[k]) for k in ['PF_months','P_accounting_months','death_occupancy_months']),60,places=10)


if __name__ == '__main__':
    unittest.main()
```
