## Supplementary material for "Synthetic Longitudinal Cohorts From Aggregate PACIFIC Data: Nonidentifiability and Conditional Uncertainty": COMPLETE_CODE: DATA_DICTIONARY.md

# Diccionario de fase 3

Todos los registros son sintéticos. Origen OS/PFS/inicio de respuesta: aleatorización. Origen DOR: inicio de respuesta. Tiempos en meses. Los campos vacíos significan no aplicable o evento no generado, según su estado, y nunca un cero implícito.

| Campo | Definición |
|---|---|
| patient_id, replicate_id | Identidad virtual compartida entre escenarios emparejados |
| mechanism | age_clock, transport_response_first o transport_nonresponse_first; forma parte de la clave completa |
| synthetic | Siempre True |
| seed_stream_id | Spawn key; semilla maestra y jerarquía en configuración y seed_streams.json |
| measurable_disease | Elegibilidad para respuesta documentada; exactamente 443 de 476 |
| response_documented | Respuesta realizada según el modelo y su distribución de inicio supuesta |
| t_response_start | Inicio en meses de calendario, entre 2 y 24; vacío sin respuesta |
| dor_duration_latent_up_to_60 | Duración auxiliar simulada; evento conocido si ≤60 meses desde respuesta |
| dor_latent_duration_status | event_within_duration_60, duration_gt_60_not_generated o not_applicable |
| t_response_end_latent | Inicio más duración auxiliar, si fin generado; puede superar el horizonte de calendario |
| t_pfs_event_within_horizon, t_P_entry_model | Primer evento PFS contable y entrada a P si ≤60 desde aleatorización; vacío si posterior |
| t_death_within_horizon | Muerte si ≤60; vacío si posterior y no generada |
| t_progression_latent | Vacío: no se identifica progresión clínica |
| pfs_event_type | bookkeeping_failure o not_observed_by_horizon |
| t_censor_pfs, t_censor_os | 60; supuesto técnico de censura administrativa |
| pfs_time_observed, os_time_observed | Mínimo entre evento y horizonte |
| pfs_event_observed, death_event_observed | Indicadores explícitos 0/1 |
| dor_censor_duration | 60 menos inicio de respuesta; vacío sin respuesta |
| dor_time_observed | Mínimo entre DOR latente y censura de duración |
| dor_event_observed | Fin de respuesta/PFS observado antes del horizonte; vacío sin respuesta |
| response_months, control_months, P_accounting_months, death_occupancy_months | Tiempos restringidos por paciente; suman 60 |

Un t_response_end_latent posterior a calendario 60 puede estar definido por el experimento auxiliar de duración y permanecer censurado en las vistas OS/PFS/DOR de seguimiento. Una duración mayor de 60 no recibe una fecha exacta de evento. No se fabrican eventos por censura. No se define el tipo clínico del evento PFS.

Los mapas `transport_*_death_assignment.csv.gz` reemplazan la muerte de A. Para materializar una cohorte alternativa hay que actualizar os_time_observed, death_event_observed, P_accounting_months y death_occupancy_months con la nueva muerte; respuesta y PFS permanecen compartidas. Los tres archivos de ejemplo completos ya incluyen esos derivados actualizados.

Las tablas de intervalos de la primera cohorte no contienen intervalos de duración cero. Los estados son C, R, P_accounting y D; incluyen elegibilidad y escenario. No representan observaciones RECIST individuales ni censuras reales del ensayo.

`cohort_distribution.csv` distingue variación entre cohortes (cohort_SD y percentiles), error Monte Carlo de su media (mean_MC_SE) y diferencia con el modelo (mean_bias). Los percentiles de `dependence_comparison.csv` son variación entre réplicas con parámetros fijos. `paired_differences.csv` utiliza la comparación emparejada y no estima efectos clínicos. `DOR_observation_check.csv` distingue supervivencia latente y KM con censura administrativa; una celda KM vacía a 60 indica falta de soporte observado.
