## Supplementary material for "Synthetic Longitudinal Cohorts From Aggregate PACIFIC Data: Nonidentifiability and Conditional Uncertainty": COMPLETE_CODE: EVIDENCE_AND_ASSUMPTIONS.md

# Registro de evidencia y supuestos

| Elemento | Clase | Estado |
|---|---|---|
| N=476; medibles 443; 126 respuestas iniciales y 132 maduras | Dato agregado publicado | Fuentes Antonia 2017 y Spigel 2022; sin tiempos individuales |
| OS/PFS y sus IC puntuales | Dato publicado | Copia conservada; IC no utilizados para variar parámetros en fase 3 |
| DOR a 12/24/36/48/60 desde respuesta | Dato publicado | Supervivencia condicional entre respondedores; no fechas desde aleatorización |
| λ y μ por tramos | Parámetro identificable bajo restricciones | Topología contable y segmentación del basal |
| Hazards DOR | Parámetro calculado bajo interpolación elegida | Exponencial por tramos; sin covarianzas ni estratificación de inicio observadas |
| Inicio desde mes 2, masas en meses 12/24 y anidamiento de primeras respuestas | Supuesto estructural | No son cuantiles publicados de inicio ni solapamientos individuales observados |
| DOR invariante al inicio | Supuesto estructural | Seleccionado para el mecanismo A; no identificado por agregados |
| Gamma compartida entre C_M y C_U | Supuesto estructural | No obliga a igualdad de supervivencia de ambos subgrupos completos |
| Sin PF→D directa y todos los eventos PFS enrutados por P | Restricción contable | No se interpreta P como progresión clínica identificada |
| Coste binario y soporte t_PFS≤t_death del transporte | Supuesto de construcción | Escenarios extremos condicionales a las historias A |
| Exactamente 443 etiquetas por cohorte | Diseño de réplicas | Respuesta se permite solo en elegibles; no establece ausencia biológica de respuesta en los otros 33 |
| Censura administrativa a calendario 60 | Supuesto técnico de observación | No reproduce la censura heterogénea del ensayo |
| Historias, áreas, conteos y asociaciones | Resultado calculado o simulado | Nunca IPD recuperados ni evidencia independiente del ensayo |

Fuentes de los agregados: [Antonia 2017](https://doi.org/10.1056/NEJMoa1709937), [Spigel 2022](https://doi.org/10.1200/JCO.21.01308). La definición de evento DOR fue verificada en la revisión basal con el [registro del ensayo](https://www.clinicaltrialsregister.eu/ctr-search/trial/2014-000336-42/results). Se conserva la separación entre fin de respuesta por evento y censura. Los hashes de las entradas están en PROVENANCE.json.

La construcción A y ambos transportes son candidatos matemáticamente factibles para los agregados especificados. No se ha comprobado su realismo a nivel individual con historias reales. No existe comparación causal con placebo, predicción individual, uso asistencial ni validación externa. No se han añadido CR/PR dinámicas ni covariables sin datos.
