## Supplementary material for "Synthetic Longitudinal Cohorts From Aggregate PACIFIC Data: Nonidentifiability and Conditional Uncertainty": COMPLETE_CODE: PHASE4_HANDOFF.md

# Entrada a fase 4

La fase 3 cierra una comparación a parámetros fijos de un proceso con edad de respuesta y dos transportes de muerte condicionados a las mismas historias respuesta/PFS. La no identificabilidad observada no agota toda dependencia posible.

La fase 4 debe separar: (1) variación de pacientes con parámetros fijos, ya cuantificada; (2) incertidumbre de entradas y parámetros; (3) incertidumbre estructural y de dependencia. No mezclar sus percentiles ni llamar IC a rangos condicionados por supuestos y rechazo de draws.

Prioridades:

1. Aplicar las familias de parámetros aceptadas en la revisión basal, reexaminando factibilidad para cohortes conjuntas: además de R≤PF y G_C≥0, exigir C_M≥0, masas válidas y elegibilidad. Algunos draws factibles marginalmente pueden fallar bajo un mecanismo conjunto. Conservar cada motivo de rechazo.
2. Estudiar inicios alternativos y dependencia DOR–inicio. Si cambia esa dependencia, volver a comprobar R, flujos y estimandos, no asumir que las marginales se preservan automáticamente.
3. Comparar asignaciones de elegibilidad/riesgo y una topología con muerte directa desde PF. Los nuevos grados de libertad no son tasas estimadas solo por disponer de una cohorte sintética; requieren parámetros de escenario explícitos.
4. Separar asignación extrema retrospectiva de un generador prospectivo de pacientes independientes. Documentar la dependencia introducida entre registros por transporte.
5. Mantener el preprint cerrado y el paquete medRxiv intactos; el desarrollo de cohortes es una extensión separada. No presentar esta etapa como validación clínica ni incorporar nuevas conclusiones al manuscrito sin revisión científica explícita.
