## Supplementary material for "Synthetic Longitudinal Cohorts From Aggregate PACIFIC Data: Nonidentifiability and Conditional Uncertainty": COMPLETE_CODE: README.md

# MARKOV–PACIFIC — fase 3 de respuesta conjunta

Implementación independiente, 14 de diciembre de 2026. Consulte `reports/fixed_joint/REPORT_ES.md`. Dos familias de mecanismo: proceso con edad de respuesta y transporte restringido; tres escenarios, 1.000 réplicas emparejadas de 476 por escenario.

## Reproducir

Python 3.12.16; dependencias científicas en `requirements-lock.txt`. Desde esta carpeta:

```sh
python -m venv .venv
.venv/bin/python -m pip install -r requirements-lock.txt
.venv/bin/python src/run_phase3.py
.venv/bin/python src/verify_exports.py
.venv/bin/python -m unittest discover -s tests -v
```

La configuración registra una especificación científica congelada a 60 meses, no un editor general de topologías. Cambiar sus supuestos requiere revisar conjuntamente código, referencias y verificaciones. La ejecución regenera los resultados de `fixed_joint`; las pruebas que comprueban resultados utilizan los archivos suministrados o la ejecución previa. No requiere acceso a archivos del proyecto padre. Las entradas y el motor de supervivencia de fase 2 se copiaron sin cambios; sus hashes están en `data/PROVENANCE.json`. Las rutas de procedencia registran el origen, pero el cálculo usa las copias locales.

## Contenido

- `src/response_model.py`: convolución continua, cotas de factibilidad y relojes acumulados.
- `src/joint_engine.py`: proceso con edad de respuesta, transporte de muertes, observación y estimandos.
- `src/survival_engine.py`: copia conservada del motor contable de fase 2.
- `src/run_phase3.py`: ejecución, comparación y trazabilidad de semillas.
- `src/verify_exports.py`: auditoría independiente por lectura de todas las exportaciones.
- `tests/`: 11 pruebas, incluyendo cuadratura independiente y transporte frente a enumeración exhaustiva.
- `outputs/fixed_joint/example_476_*.csv`: primera réplica completa por escenario; no seleccionada por ajuste.
- `outputs/fixed_joint/age_clock_patients.csv.gz`: las 476.000 historias base.
- `outputs/fixed_joint/transport_*_death_assignment.csv.gz`: dos mapas de muerte alternativos; se unen a la base por patient_id y replicate_id, sustituyendo la muerte y recalculando sus derivados. No se deben conservar los campos derivados de muerte de A al interpretar B/C.
- `outputs/fixed_joint/cohort_metrics.csv`: 3.000 filas de resúmenes emparejados.
- `reports/fixed_joint/`: informe, figura, verificaciones y protección de entregas previas.

## Contrato de interpretación

Los transportes preservan exactamente las marginales de cada cohorte base y cambian asociaciones retrospectivas. El alcance del transporte es asignación de muerte condicionada a la misma historia de respuesta/PFS; no es una búsqueda general de toda dependencia posible entre inicio, DOR y PFS. Los extremos no son estimaciones clínicas ni límites universales. Los escenarios B/C introducen dependencia entre individuos de una cohorte; las réplicas sí son independientes. No se tratan los tres escenarios como tres muestras independientes.

Datos publicados, parámetros identificables bajo restricciones, supuestos y resultados simulados están separados en el informe y `EVIDENCE_AND_ASSUMPTIONS.md`. El basal conserva su discrepancia de PFS a 60 meses. La incertidumbre de parámetros no se simula en esta fase; se mantiene separada de variación entre cohortes. El modelo no identifica progresión clínica ni efectos causales. El preprint cerrado permanece intacto.

La referencia continua de tiempo en respuesta es 10,157591 meses; el preprint usa un cálculo en malla de extremo derecho de 10,160894. Se documenta esta diferencia numérica de 0,003303 meses; no se ha recalibrado el modelo. La KM DOR a duración 60 no es estimable en una cohorte con seguimiento de calendario 60 e inicios desde mes 2.

El manifiesto `SHA256SUMS.csv` cubre el paquete. No se ha depositado públicamente ni asignado DOI o nueva licencia.
