## Supplementary material for "Synthetic Longitudinal Cohorts From Aggregate PACIFIC Data: Nonidentifiability and Conditional Uncertainty": COMPLETE_CODE: REPORT_ES.md

# Fase 3 — acoplamiento de respuesta y supervivencia

14 de diciembre de 2026. **Implementada y ejecutada con parámetros fijos.** Se comparan un mecanismo generativo con edad de respuesta y dos transportes restringidos que producen acoplamientos completos alternativos. El preprint y las fases anteriores se conservan intactos.

## Hallazgo principal

Las marginales de respuesta, DOR, PFS y OS no determinan una asociación individual única entre respuesta y supervivencia. En estas 1.000 réplicas emparejadas de 476, la media de la fracción viva a 60 meses entre quienes presentan respuesta documentada virtual cambia de **65,9%** en A a **52,4%** en B y **93,0%** en C. Cada transporte conserva exactamente el multiconjunto de muertes, las historias de respuesta y los primeros eventos PFS de su réplica base.

Estos porcentajes describen escenarios retrospectivos construidos. No son resultados observados de PACIFIC, predicciones para un respondedor ni efectos de responder. Los transportes son extremos de una función de coste dentro de la familia estudiada, no límites universales para todas las dependencias compatibles con PACIFIC.

## Especificación de los mecanismos

**A — Proceso con edad de respuesta.** Se utilizan las masas 126/476 y 132/476, con inicio supuesto entre meses 2–12 y 12–24. La DOR sigue el hazard exponencial por duración de la fuente publicada. Se mantienen exactamente 443 etiquetas de enfermedad medible y 33 fuera de ese denominador por cohorte. La respuesta documentada solo puede iniciarse en los elegibles. Su recuento fluctúa; no se fuerza que sean exactamente 126 o 132 por cohorte. Interpretar 126 y 132 como masas acumuladas de primera respuesta supone anidamiento entre los cortes; los agregados publicados no identifican solapamientos ni reclasificaciones individuales.

Las funciones de referencia son:

```text
R(t) = integral S_DOR(t-u) f(u) du
E_R(t) = integral h_DOR(t-u) S_DOR(t-u) f(u) du
C(t) = PF(t)-R(t)
G_C(t) = lambda(t) PF(t)-E_R(t)
gamma(t) = G_C(t)/C(t)
C_U(t) = (33/476) exp[-integral_0^t gamma(s) ds]
C_M(t) = C(t)-C_U(t)
alpha_M(t) = f(t)/C_M(t)
K_M(t) = -log[C_M(t)/(443/476)]
```

Los elegibles en C tienen riesgos competitivos alpha_M de entrar en R y gamma de entrar en P; quienes quedan fuera del denominador solo tienen salida gamma. En R, el reloj depende del tiempo desde su inicio y termina en un primer evento PFS contable. Tras entrar en P se usa mu(t) de calendario para la muerte. Se cumple R'=f−E_R y PF'=−lambda PF, por lo que la construcción conserva las marginales de referencia. No se impone igualdad de OS/PFS entre los dos subgrupos de elegibilidad.

**B y C — Transporte restringido de tiempos de muerte.** Se parte de las mismas historias A y se reasigna sin reemplazo el mismo conjunto de tiempos de muerte entre individuos que ya han entrado en P. En B se priorizan quienes han tenido respuesta documentada; en C, quienes no la tienen. La asignación respeta t_PFS≤t_death, no modifica inicio o duración de respuesta y conserva que su final observado coincide con el primer evento PFS. Los empates de prioridad dentro de un grupo se resuelven con números aleatorios independientes y semillas registradas.

La factibilidad está garantizada por la asignación original A. Ordenando las muertes, en cada paso debe existir al menos un paciente elegible para ese tiempo. El argumento de intercambio permite elegir primero la categoría preferida disponible sin perder una asignación óptima del coste binario. El algoritmo se contrastó también con enumeración exhaustiva en un caso pequeño.

El conjunto de entradas a P y el conjunto de muertes se conservan: de ahí que P(t), D(t), OS(t) y PFS(t) permanezcan iguales en todos los tiempos, no solo en los landmarks. R(t), C(t), F_R y DOR tampoco cambian. Las historias individuales y sus asociaciones sí cambian. B/C son construcciones retrospectivas por cohorte y crean dependencia entre registros por asignación sin reemplazo; no son un algoritmo predictivo prospectivo. Las réplicas son independientes, y los tres mecanismos de una réplica son emparejados.

**Alcance del transporte.** Se explora la asociación respuesta–muerte condicionada al mismo acoplamiento inicio/DOR/PFS de A. No se ha resuelto un transporte general que cambie simultáneamente la dependencia entre inicio de respuesta, DOR y PFS. Esa restricción se mantiene visible para no presentar tres escenarios como una exploración exhaustiva de la no identificabilidad.

## Factibilidad en todo el soporte

No se utiliza únicamente R≤PF en una malla. Para cada intervalo se acota PF por su valor final y R por una cota que usa el inicio más tardío de cada masa:

```text
R(t) <= (126/476) S_DOR(max(0,t-12))
        + (6/476) S_DOR(max(0,t-24))
E_R(t) <= max(h_DOR) R(t)
C_M(t) >= C(t)-33/476, si gamma >= 0
```

Las cotas se evalúan en intervalos de como máximo un mes, separados además en todos los nudos de calendario y convolución. Cubren ambos lados de los cambios de hazard. Sus menores límites inferiores conservadores son:

| Función | Menor cota inferior uniforme |
|---|---:|
| C | 0.159989513 |
| G_C, por mes | 0.000625510 |
| C_M | 0.090661782 |

Son cotas inferiores, no estimaciones de los mínimos exactos. La positividad de C permite definir gamma; la de G_C implica gamma≥0, de donde C_U≤33/476 y la cota de C_M. Todo ello certifica factibilidad del mecanismo elegido en 0–60 bajo su especificación.

## Verificación numérica

- Convergencia con **952.000 individuos**: proporción exacta 443/476 de elegibilidad. Los 41 controles de marginales, áreas, masas de inicio y DOR latente pasan. La mayor discrepancia fue 1.470 errores estándar Monte Carlo.
- **1.000 cohortes emparejadas de 476 por mecanismo**: pasan los controles de medias; las etiquetas medibles son exactamente 443 por cohorte.
- Los **2.000 transportes** conservaron los estimandos agregados de sus respectivas cohortes base. No se redondearon probabilidades para imponer conteos.
- **11 tests** pasan: convolución frente a cuadratura independiente, balance de masa, cotas de soporte, elegibilidad, temporalidad, transporte frente a enumeración exhaustiva, conservación de áreas, reproducción y Kaplan–Meier con censura.
- Auditoría independiente de los archivos exportados: 476.000 historias base y 952.000 asignaciones alternativas verificadas de nuevo; sumas de tiempos y resúmenes coinciden.

Los relojes acumulados se integran por intervalos suaves con tolerancias ODE de 2e−11/2e−12. La inversión usa una malla de 0,01 meses. Al refinar a 0,005 y comparar 100.001 presupuestos por reloj, la mayor diferencia fue de 0,000001625 meses, inferior al umbral fijado de 0,00002. Es una comprobación de refinamiento numérico, no un rango de incertidumbre científica.

Los márgenes Monte Carlo usan alpha familiar 0,001 y corrección de Bonferroni por 41 estimandos. Para N grande se respeta la varianza por estratos de elegibilidad fijos; para la DOR latente condicional se usan límites binomiales. Las medias de réplicas se evalúan con su error estándar entre réplicas. Las aproximaciones normales se declaran como tales. No se seleccionó una nueva semilla para mejorar el ajuste.

## Marginales de referencia y media simulada

| Magnitud | Referencia analítica continua | Media de 1.000 cohortes A |
|---|---:|---:|
| Respuesta, meses | 10.1576 | 10.1319 |
| PF sin respuesta activa, meses | 18.4490 | 18.4469 |
| P contable, meses | 10.7073 | 10.7076 |
| Ocupación de muerte, meses | 20.6861 | 20.7135 |
| OS a 60 meses, % | 42.52 | 42.43 |
| PFS a 60 meses, % | 30.90 | 30.83 |

Las mismas medias agregadas se conservan en B y C. La media finita de respuesta de 10,1319 meses es un resultado Monte Carlo con error estándar de 0,0286 meses, no una actualización del estimando del preprint. La referencia continua es 10,157591 meses frente a 10,160894 del cálculo del preprint en malla de 0,05 con incrementos al extremo derecho: diferencia conocida de −0,003303 meses por discretización, no por recalibración. Ambos redondean a 10,16.

La PFS basal a 60 meses sigue en 30,8991%, frente al 33,1% publicado. El generador reproduce esa especificación; no elimina su discrepancia con PACIFIC. Los puntos 48/60 se conservan fuera del ajuste basal.

## Asociaciones retrospectivas alternativas

| Mecanismo | Media de fracción viva a 60 entre respondedores virtuales | P2,5–P97,5 entre réplicas |
|---|---:|---:|
| A. Reloj de edad de respuesta | 65.88% | 57.69–73.69% |
| B. Transporte: respuesta primero | 52.44% | 44.00–60.56% |
| C. Transporte: sin respuesta documentada primero | 93.04% | 81.29–100.00% |

Quienes responden se identifican retrospectivamente y han debido sobrevivir hasta su inicio de respuesta. Estas fracciones están sujetas a esa selección y al tiempo inmortal; no deben interpretarse como ventaja causal de responder. B/C extremizan muertes de respondedores dentro de los tiempos y restricciones de cada réplica. No representan mecanismos clínicos estimados ni intervalos de confianza. Sus percentiles describen variación de cohortes a parámetros fijos.

![Comparación de marginales y asociaciones](joint_comparison.png)

Izquierda: líneas de referencia analítica y medias simuladas; las tres construcciones comparten las marginales. Derecha: cajas P25–P75 y mediana; bigotes P2,5–P97,5 entre réplicas, sin valores extremos dibujados.

## DOR y censura: dos comprobaciones distintas

La DOR auxiliar se simula desde inicio de respuesta hasta duración 60. Permite contrastar sus probabilidades de supervivencia con la curva de entrada, incluyendo 60 meses. Esa comprobación usa cantidades latentes generadas por el modelo, no seguimiento observado del ensayo. La vista observada de la cohorte se censura a mes 60 desde aleatorización. Como el inicio más temprano es el mes 2, no puede aportar 60 meses observados de DOR. Por ello, la salida Kaplan–Meier a duración 60 se deja vacía con estado no estimable.

| Duración desde respuesta | DOR de entrada | DOR latente simulada | KM con censura administrativa |
|---|---:|---:|---:|
| 12 | 0.8110 | 0.8104 | 0.8104 |
| 24 | 0.7000 | 0.6995 | 0.6995 |
| 36 | 0.5870 | 0.5879 | 0.5879 |
| 48 | 0.5300 | 0.5299 | 0.5298 |
| 60 | 0.5110 | 0.5112 | No estimable |

No se convierte una censura en fin de respuesta ni se inventa el evento en 60. Algunas duraciones auxiliares tienen un evento latente que cae después del horizonte de calendario; permanecen censuradas en la vista observada. Las duraciones mayores de 60 se registran como superiores a 60 y no se extrapola su evento.

## Datos, identificación, supuestos y resultados

| Categoría | Contenido en esta fase |
|---|---|
| Publicado | N=476, denominador medible 443, 126 y 132 respuestas, landmarks OS/PFS, supervivencia DOR; respuesta madura incluye no confirmadas |
| Identificable bajo restricciones | Tasas de la topología PF/P/D y hazards DOR bajo interpolación exponencial elegida |
| Supuesto estructural | Inicio 2/12/24, DOR invariante al inicio, salida de R en primer evento PFS, gamma compartida entre C_M/C_U, ausencia PF→D directa, reglas de transporte, elegibilidad exacta por réplica y censura administrativa |
| Resultado calculado o simulado | Cotas, ocupaciones, áreas, historias, DOR latente, conteos y asociaciones por mecanismo |

PFS→P y P→D conservan una interpretación contable. No se identifica si cada evento PFS es progresión o muerte sin progresión. `t_progression_latent` queda vacío. Los 33 fuera del denominador medible no reciben respuesta documentada; no se establece ausencia de respuesta biológica. No se generan CR/PR separados, covariables, tratamientos ni predicciones individuales.

## Entrega y paso siguiente

El paquete incluye código autónomo, configuración, entradas con procedencia, verificador de exportaciones, tests, tres ejemplos completos de 476, historias base comprimidas y mapas de muerte alternativos que se unen por patient_id y réplica. No es necesario triplicar las columnas de respuesta/PFS compartidas. Las claves completas de escenarios incorporan mecanismo; los identificadores de pacientes se comparten deliberadamente en la comparación emparejada.

La fase 4 debe separar variación de pacientes, incertidumbre paramétrica y supuestos estructurales. Sigue pendiente ampliar la dependencia inicio/DOR/PFS y la topología con muerte directa, junto con hipótesis clínicas que no pueden estimarse solo con estos agregados. No se modifica el preprint ni se publican estos resultados como validación clínica.
