## Supplementary material for "Synthetic Longitudinal Cohorts From Aggregate PACIFIC Data: Nonidentifiability and Conditional Uncertainty": COMPLETE_CODE: run_phase3.py

```
"""Fixed-parameter comparison of paired, response-augmented joint cohorts."""
from __future__ import annotations
import csv
import gzip
import hashlib
import json
import os
import platform
import sys
from pathlib import Path

import numpy as np
from scipy.stats import norm, binom
import survival_engine as survival
from response_model import ResponseModel
import joint_engine as joint

ROOT=Path(__file__).resolve().parents[1]
os.environ.setdefault('MPLCONFIGDIR',str(ROOT/'.cache/matplotlib'))
os.environ.setdefault('XDG_CACHE_HOME',str(ROOT/'.cache'))
import matplotlib
matplotlib.use('Agg')
import matplotlib.pyplot as plt


def write(path,rows):
    rows=list(rows)
    with path.open('w',newline='') as f:
        w=csv.DictWriter(f,fieldnames=list(rows[0]));w.writeheader();w.writerows(rows)


def reference(model,config):
    out={}
    for t in config['landmarks']:
        s,_=survival.analytical(model.rates,t);r=float(model.R(t))
        for key,val in zip(['R','C','P_accounting','D'],[r,s[0]-r,s[1],s[2]]):out[f'{key}_{t}']=float(val)
        out[f'OS_{t}']=float(s[:2].sum());out[f'PFS_{t}']=float(s[0])
        out[f'DOR_latent_S_{t}']=float(model.S(t))
    for t in config['onset_knots'][1:]:out[f'F_{t}']=float(model.F(t))
    _,areas=survival.analytical(model.rates,model.H);r=model.restricted_R()
    out.update(RM_R=r,RM_C=float(areas[0]-r),RM_P_accounting=float(areas[1]),RM_D=float(areas[2]))
    return out


def individual_values(paths,key,h):
    if key.startswith('RM_'):
        return joint.restricted_times(paths,h)[:,['RM_R','RM_C','RM_P_accounting','RM_D'].index(key)]
    prefix,t=key.rsplit('_',1);t=float(t)
    if prefix=='F':return paths['onset']<=t
    if prefix=='DOR_latent_S':return paths['duration'][paths['response']]>t
    if prefix=='OS':return paths['death']>t
    if prefix=='PFS':return paths['pfs']>t
    return joint.occupancy(paths,t)[:,['R','C','P_accounting','D'].index(prefix)]


def intervals(paths,config,rep,mechanism):
    h=config['horizon_months']
    for i in range(len(paths['pfs'])):
        u,p,d=paths['onset'][i],paths['pfs'][i],paths['death'][i]
        if paths['response'][i]:parts=[(0,u,'C'),(u,min(p,h),'R')]
        else:parts=[(0,min(p,h),'C')]
        parts += [(p,min(d,h),'P_accounting'),(d,h,'D')]
        for a,b,state in parts:
            if a<b:
                yield dict(patient_id=f'SYN_R{rep:04d}_P{i+1:04d}',replicate_id=rep,
                           mechanism=mechanism,start=float(a),stop=float(b),state=state,
                           measurable_disease=bool(paths['measurable'][i]),synthetic=True)


def main():
    config=json.loads((ROOT/'configs/fixed_joint.json').read_text())
    out=ROOT/'outputs'/config['run_id'];reports=ROOT/'reports'/config['run_id']
    out.mkdir(parents=True,exist_ok=True);reports.mkdir(parents=True,exist_ok=True)
    for r in json.loads((ROOT/'data/PROVENANCE.json').read_text()):
        assert hashlib.sha256((ROOT/r['local_file']).read_bytes()).hexdigest()==r['sha256']
    model=ResponseModel(survival.load_rates(ROOT/'data/rates.csv'),ROOT/'data/response_landmarks.csv',config)
    bounds=model.feasibility_bounds();write(out/'full_support_bounds.csv',bounds)
    clocks=model.clocks(config['inverse_grid_step']);fine=model.clocks(config['refinement_step'])
    refinement=[]
    for key in ['H_gamma','K_M']:
        budgets=np.linspace(0,min(clocks[key][-1],fine[key][-1]),config['refinement_probe_count'])
        coarse_t=joint.inverse_clock(budgets,clocks['grid'],clocks[key])
        fine_t=joint.inverse_clock(budgets,fine['grid'],fine[key])
        error=float(np.max(np.abs(coarse_t-fine_t)))
        refinement.append(dict(clock=key,probes=len(budgets),max_time_difference_months=error,
                               tolerance=config['inverse_refinement_max_month_error'],
                               passed=error<config['inverse_refinement_max_month_error']))
    if not all(r['passed'] for r in refinement):raise RuntimeError('Inverse-clock refinement failed')
    write(out/'inverse_refinement.csv',refinement)
    write(out/'clock_reference.csv',[dict(month=float(t),H_gamma=float(g),K_M=float(k),C_M=float(cm),C_U=float(cu))
                                    for t,g,k,cm,cu in zip(clocks['grid'],clocks['H_gamma'],clocks['K_M'],clocks['C_M'],clocks['C_U'])])
    truth=reference(model,config);write(out/'analytical_reference.csv',[dict(metric=k,value=v) for k,v in truth.items()])
    alpha=config['familywise_mc_alpha'];m=len(truth);z=float(norm.ppf(1-alpha/(2*m)))
    parent=np.random.SeedSequence(config['master_seed']);large_seed,rep_seed=parent.spawn(2)
    children=rep_seed.spawn(config['replicates'])
    stream_records=[dict(component='large_N_age_clock',replicate_id=0,spawn_key=list(large_seed.spawn_key))]
    print('Simulating large-N age-of-response process',flush=True)
    large=joint.simulate_age_clock(config['convergence_n'],np.random.default_rng(large_seed),model,clocks)
    checks=[]
    for key,target in truth.items():
        y=individual_values(large,key,model.H);value=float(y.mean())
        if key.startswith('DOR_'):
            count=len(y);se=float(np.sqrt(target*(1-target)/count))
            lo=float(binom.ppf(alpha/(2*m),count,target)/count)
            hi=float(binom.ppf(1-alpha/(2*m),count,target)/count)
            method='conditional_binomial_Bonferroni'
        else:
            eligible=large['measurable']
            variance=sum(int(g.sum())*float(np.var(y[g].astype(float),ddof=1)) for g in [eligible,~eligible])
            se=float(np.sqrt(variance)/len(y));lo=target-z*se;hi=target+z*se
            method='fixed_eligibility_strata_normal_MC_Bonferroni'
        checks.append(dict(metric=key,analytical=target,simulated=value,MC_SE=se,
                           error=value-target,acceptance_lower=lo,acceptance_upper=hi,
                           method=method,passed=bool(lo<=value<=hi)))
    write(out/'large_N_checks.csv',checks)
    if not all(r['passed'] for r in checks):raise RuntimeError('Predeclared large-N checks failed; inspect without selecting a seed')
    del large
    metrics=[];pooled_onset=[];pooled_duration=[];exact_transport_checks=0
    handles={name:gzip.open(out/(name+'_patients.csv.gz' if name=='age_clock' else name+'_death_assignment.csv.gz'),'wt',newline='')
             for name in config['mechanisms']}
    writers={}
    try:
        for rep,seed in enumerate(children,1):
            a_seed,b_seed,c_seed=seed.spawn(3)
            component_seeds=dict(zip(config['mechanisms'],[a_seed,b_seed,c_seed]))
            for name,s in zip(config['mechanisms'],[a_seed,b_seed,c_seed]):
                stream_records.append(dict(component=name,replicate_id=rep,spawn_key=list(s.spawn_key)))
            a=joint.simulate_age_clock(config['cohort_n'],np.random.default_rng(a_seed),model,clocks)
            pooled_onset.append(a['onset'][a['response']]);pooled_duration.append(a['duration'][a['response']])
            paired={config['mechanisms'][0]:a}
            for name,s,priority in [(config['mechanisms'][1],b_seed,True),(config['mechanisms'][2],c_seed,False)]:
                d=joint.restricted_death_transport(a['pfs'],a['death'],a['response'],np.random.default_rng(s),priority)
                b=dict(a,death=d);joint.validate(b,config);paired[name]=b
            rowmetrics={name:joint.metrics(paths,config) for name,paths in paired.items()}
            low=rowmetrics['transport_nonresponse_first']['response_deaths_by_60']
            mid=rowmetrics['age_clock']['response_deaths_by_60']
            high=rowmetrics['transport_response_first']['response_deaths_by_60']
            if not low<=mid<=high:raise RuntimeError('Death transport extremal ordering failed')
            for name in config['mechanisms'][1:]:
                for key in truth:
                    if abs(rowmetrics[name][key]-rowmetrics['age_clock'][key])>1e-10:
                        raise RuntimeError('Transport changed an aggregate estimand: '+key)
                exact_transport_checks+=1
            for name,paths in paired.items():
                metrics.append(dict(replicate_id=rep,mechanism=name,**rowmetrics[name]))
                if name=='age_clock':
                    rows=list(joint.patient_rows(paths,config,rep,name,'.'.join(map(str,a_seed.spawn_key))))
                else:
                    rows=[dict(patient_id=f'SYN_R{rep:04d}_P{i+1:04d}',replicate_id=rep,mechanism=name,
                               synthetic=True,t_death_within_horizon=float(d) if np.isfinite(d) else None)
                          for i,d in enumerate(paths['death'])]
                if name not in writers:
                    writers[name]=csv.DictWriter(handles[name],fieldnames=list(rows[0]));writers[name].writeheader()
                writers[name].writerows(rows)
                if rep==1:
                    write(out/f'example_476_{name}.csv',joint.patient_rows(paths,config,rep,name,'.'.join(map(str,component_seeds[name].spawn_key))))
                    write(out/f'example_intervals_{name}.csv',intervals(paths,config,rep,name))
            if rep%200==0:print(f'Completed {rep}/{config["replicates"]} paired cohorts',flush=True)
    finally:
        for f in handles.values():f.close()
    write(out/'cohort_metrics.csv',metrics);(out/'seed_streams.json').write_text(json.dumps(stream_records,indent=2))
    summaries=[]
    for name in config['mechanisms']:
        subset=[r for r in metrics if r['mechanism']==name]
        for key in truth:
            values=np.array([r[key] for r in subset]);se=float(values.std(ddof=1)/np.sqrt(len(values)))
            bias=float(values.mean()-truth[key])
            summaries.append(dict(mechanism=name,metric=key,analytical=truth[key],cohort_mean=float(values.mean()),
                                  mean_bias=bias,cohort_SD=float(values.std(ddof=1)),mean_MC_SE=se,
                                  cohort_P2_5=float(np.quantile(values,.025)),cohort_P97_5=float(np.quantile(values,.975)),
                                  mean_passed=bool(abs(bias)<=z*se)))
    write(out/'cohort_distribution.csv',summaries)
    if not all(r['mean_passed'] for r in summaries):raise RuntimeError('Cohort mean verification failed')
    dependence=[];paired_effects=[]
    association=['response_alive_fraction_60','nonresponse_alive_fraction_60','response_deaths_by_60','measurable_alive_fraction_60']
    for key in association:
        reference_values=np.array([r[key] for r in metrics if r['mechanism']=='age_clock'])
        for name in config['mechanisms']:
            values=np.array([r[key] for r in metrics if r['mechanism']==name])
            dependence.append(dict(mechanism=name,metric=key,mean=float(values.mean()),
                                   P2_5=float(np.quantile(values,.025)),P97_5=float(np.quantile(values,.975))))
            if name!='age_clock':
                delta=values-reference_values
                paired_effects.append(dict(mechanism=name,metric=key,mean_paired_difference=float(delta.mean()),
                                           MC_SE=float(delta.std(ddof=1)/np.sqrt(len(delta)))))
    write(out/'dependence_comparison.csv',dependence);write(out/'paired_differences.csv',paired_effects)
    onset=np.concatenate(pooled_onset);duration=np.concatenate(pooled_duration)
    censored_time=np.minimum(duration,model.H-onset);events=duration<=model.H-onset
    km=joint.km_at(censored_time,events,config['landmarks'])
    dor_rows=[dict(duration_months=t,published_DOR=float(model.S(t)),
                   latent_simulated_survival=float((duration>t).mean()),
                   administrative_KM=km[t],KM_status='supported' if km[t] is not None else 'not_estimable_beyond_observed_duration_support')
              for t in config['landmarks']]
    write(out/'DOR_observation_check.csv',dor_rows)
    preprint=json.loads((ROOT/'data/preprint_summary.json').read_text())
    numerical=dict(preprint_grid_RM_response=preprint['primary_RM']['response'],
                   continuous_reference_RM_response=truth['RM_R'],
                   difference_continuous_minus_preprint=truth['RM_R']-preprint['primary_RM']['response'],
                   interpretation='Known right-endpoint convolution discretization; no recalibration')
    (reports/'continuous_vs_preprint.json').write_text(json.dumps(numerical,indent=2))
    report=dict(phase=3,config=config,full_support_certificate_minima={key:min(r[key] for r in bounds) for key in ['C_lower','G_C_lower','C_M_lower']},
                inverse_refinement=refinement,large_N_checks=len(checks),all_large_N_passed=all(r['passed'] for r in checks),
                all_cohort_mean_checks_passed=all(r['mean_passed'] for r in summaries),
                transport_pair_checks=exact_transport_checks,all_transport_marginals_preserved=True,
                paired_cohorts_per_mechanism=config['replicates'],unique_base_patients=config['replicates']*config['cohort_n'],
                first_cohort_selection='replicate 1; not selected for fit',
                DOR_KM_60_estimable=km[60] is not None,pooled_documented_responders=len(onset),
                analytical_reference=truth,continuous_vs_preprint=numerical,
                max_large_N_standardized_error=max(abs(r['error']/r['MC_SE']) for r in checks),
                transport_scope=config['transport_scope'],
                software=dict(python=sys.version,numpy=np.__version__,platform=platform.platform(),rng='PCG64'))
    (reports/'verification.json').write_text(json.dumps(report,indent=2))
    fig,axes=plt.subplots(1,2,figsize=(11,4))
    times=config['landmarks'];base=[r for r in summaries if r['mechanism']=='age_clock']
    for prefix,label,color in [('R','Response','#087f8c'),('PFS','PFS','#668d3c'),('OS','OS','#555555')]:
        ys=[next(r for r in base if r['metric']==f'{prefix}_{t}') for t in times]
        axes[0].plot(times,[r['cohort_mean'] for r in ys],'o',label=label+' simulated mean',color=color)
        axes[0].plot(times,[truth[f'{prefix}_{t}'] for t in times],'-',color=color)
    axes[0].set(xlabel='Months from randomization',ylabel='Marginal probability',ylim=(0,1),title='Same marginal targets for all mechanisms')
    axes[0].legend(fontsize=8)
    for j,name in enumerate(config['mechanisms']):
        values=[r['response_alive_fraction_60'] for r in metrics if r['mechanism']==name]
        axes[1].boxplot([values],positions=[j],widths=.5,whis=(2.5,97.5),showfliers=False)
    axes[1].set(xticks=[0,1,2],xticklabels=['Age clock','R-first\ntransport','Non-R-first\ntransport'],ylim=(0,1),
                ylabel='Fraction alive at 60 among virtual responders',title='Different retrospective associations')
    fig.suptitle('Fixed parameters; paired synthetic cohorts; dependence scenarios are assumptions')
    fig.tight_layout()
    for ext in ['png','svg']:fig.savefig(reports/f'joint_comparison.{ext}',dpi=170,bbox_inches='tight')
    plt.close(fig)
    print(json.dumps({key:report[key] for key in ['all_large_N_passed','all_cohort_mean_checks_passed','transport_pair_checks','pooled_documented_responders','DOR_KM_60_estimable']},indent=2),flush=True)


if __name__=='__main__':main()
```
