## Supplementary material for "Synthetic Longitudinal Cohorts From Aggregate PACIFIC Data: Nonidentifiability and Conditional Uncertainty": COMPLETE_CODE: verify_exports.py

```
"""Read back complete base histories and both death maps, without the sampler."""
import csv
import gzip
import json
import math
from contextlib import ExitStack
from pathlib import Path
import numpy as np

ROOT=Path(__file__).resolve().parents[1]


def verify():
    config=json.loads((ROOT/'configs/fixed_joint.json').read_text())
    out=ROOT/'outputs'/config['run_id'];reports=ROOT/'reports'/config['run_id']
    h=config['horizon_months'];names=config['mechanisms']
    metrics={}
    with (out/'cohort_metrics.csv').open() as f:
        for r in csv.DictReader(f):metrics[int(r['replicate_id']),r['mechanism']]=r
    def number(x):return float(x) if x else math.inf
    totals=0;map_totals=0;group=[];completed=0;worst=0.

    def close_group(records):
        nonlocal completed,worst
        if not records:return
        rep=int(records[0][0]['replicate_id'])
        if len(records)!=config['cohort_n']:raise ValueError('Wrong cohort size')
        if sum(r[0]['measurable_disease']=='True' for r in records)!=config['measurable_n']:
            raise ValueError('Wrong eligibility denominator')
        p=np.array([number(r[0]['t_pfs_event_within_horizon']) for r in records])
        onsets=np.array([number(r[0]['t_response_start']) for r in records])
        response=np.isfinite(onsets)
        dor=np.array([number(r[0]['dor_duration_latent_up_to_60']) for r in records])
        response_times=np.zeros(len(records));response_times[response]=np.minimum(dor[response],h-onsets[response])
        base_deaths=np.array([number(r[0]['t_death_within_horizon']) for r in records])
        for j,name in enumerate(names):
            deaths=np.array([number(r[j]['t_death_within_horizon']) for r in records])
            if np.any(deaths<p) or not np.array_equal(np.sort(deaths),np.sort(base_deaths)):
                raise ValueError('Support or death-time marginal changed')
            amounts=np.column_stack([response_times,np.minimum(p,h)-response_times,
                                    np.minimum(deaths,h)-np.minimum(p,h),h-np.minimum(deaths,h)])
            if np.min(amounts)<-1e-12:raise ValueError('Negative state time')
            worst=max(worst,float(np.max(np.abs(amounts.sum(axis=1)-h))))
            means=amounts.mean(axis=0)
            record=metrics[rep,name]
            for key,expected in zip(['RM_R','RM_C','RM_P_accounting','RM_D'],means):
                if abs(float(record[key])-expected)>1e-10:raise ValueError('Exported summary and histories differ')
            if int(record['documented_responders'])!=int(response.sum()):raise ValueError('Wrong responder count')
            if int(record['response_deaths_by_60'])!=int((response&np.isfinite(deaths)).sum()):raise ValueError('Wrong responder death association')
            for t in config['landmarks']:
                for key,expected in [(f'OS_{t}',np.mean(deaths>t)),(f'PFS_{t}',np.mean(p>t))]:
                    if abs(float(record[key])-expected)>1e-12:raise ValueError('Exported survival mismatch')
        completed+=1

    with ExitStack() as stack:
        readers=[]
        for name in names:
            file=name+'_patients.csv.gz' if name=='age_clock' else name+'_death_assignment.csv.gz'
            readers.append(csv.DictReader(stack.enter_context(gzip.open(out/file,'rt',newline=''))))
        for rows in zip(*readers,strict=True):
            base=rows[0];rep=int(base['replicate_id'])
            if group and rep!=int(group[0][0]['replicate_id']):close_group(group);group=[]
            expected_id=f'SYN_R{rep:04d}_P{len(group)+1:04d}'
            for name,r in zip(names,rows):
                if r['patient_id']!=expected_id or int(r['replicate_id'])!=rep or r['mechanism']!=name or r['synthetic']!='True':
                    raise ValueError('Incorrect keys or synthetic labeling')
            p=number(base['t_pfs_event_within_horizon']);d=number(base['t_death_within_horizon'])
            r=base['response_documented']=='True';u=number(base['t_response_start']);v=number(base['dor_duration_latent_up_to_60'])
            if bool(r)!=math.isfinite(u) or base['t_progression_latent']!='':raise ValueError('Invalid response or clinical event labeling')
            if base['measurable_disease']=='False' and r:raise ValueError('Ineligible documented response')
            if r:
                if not config['onset_knots'][0]<=u<config['onset_knots'][-1]:raise ValueError('Invalid onset support')
                if math.isfinite(v) and not 0<v<=60:raise ValueError('Invalid latent DOR')
                if math.isfinite(v) and abs(number(base['t_response_end_latent'])-u-v)>1e-10:raise ValueError('Wrong latent response end')
                if math.isfinite(p) and abs(p-u-v)>1e-10:raise ValueError('DOR end differs from first PFS event')
                if not math.isfinite(p) and u+v<=h:raise ValueError('Lost response-ending event')
                if abs(float(base['dor_time_observed'])-min(v,h-u))>1e-10:raise ValueError('Wrong DOR censoring')
                if int(base['dor_event_observed'])!=int(math.isfinite(p)):raise ValueError('Wrong DOR event indicator')
            elif any(base[k] for k in ['t_response_end_latent','dor_time_observed','dor_event_observed']):
                raise ValueError('Nonresponder has DOR data')
            for time,indicator,observed in [(p,'pfs_event_observed','pfs_time_observed'),(d,'death_event_observed','os_time_observed')]:
                if math.isfinite(time) and not 0<=time<=h:raise ValueError('Event outside horizon')
                if int(base[indicator])!=int(math.isfinite(time)) or float(base[observed])!=min(time,h):raise ValueError('Wrong endpoint censoring')
            group.append(rows);totals+=1;map_totals+=2
        close_group(group)
    if completed!=config['replicates'] or totals!=config['replicates']*config['cohort_n'] or worst>1e-10:
        raise ValueError('Incomplete export')
    result=dict(status='pass',base_patient_records=totals,death_assignment_records=map_totals,
                paired_replicates=completed,mechanisms=len(names),exact_eligible_per_cohort=config['measurable_n'],
                all_keys_and_synthetic_labels_verified=True,all_transport_marginals_preserved=True,
                histories_match_exported_metrics=True,clinical_progression_unassigned=True,max_horizon_sum_error=worst)
    (reports/'export_verification.json').write_text(json.dumps(result,indent=2))
    return result


if __name__=='__main__':print(json.dumps(verify(),indent=2))
```
