## Supplementary material for "Synthetic Longitudinal Cohorts From Aggregate PACIFIC Data: Nonidentifiability and Conditional Uncertainty": COMPLETE_CODE: test_phase3.py

```
import csv
import itertools
import json
import sys
import unittest
from pathlib import Path
import numpy as np
from scipy.integrate import quad

ROOT=Path(__file__).resolve().parents[1]
sys.path.insert(0,str(ROOT/'src'))
import survival_engine as survival
from response_model import ResponseModel
import joint_engine as joint


class JointTests(unittest.TestCase):
    @classmethod
    def setUpClass(cls):
        cls.config=json.loads((ROOT/'configs/fixed_joint.json').read_text())
        cls.model=ResponseModel(survival.load_rates(ROOT/'data/rates.csv'),ROOT/'data/response_landmarks.csv',cls.config)
        cls.clocks=cls.model.clocks(.01)

    def test_onset_counts_and_published_duration_landmarks(self):
        m=self.model
        np.testing.assert_allclose(m.F([0,2,12,24,60]),[0,0,126/476,132/476,132/476],atol=1e-15)
        np.testing.assert_allclose(m.S(m.dor_times),m.dor_values,atol=1e-14)
        self.assertAlmostEqual(m.restricted_R(),10.15759146965943,places=10)

    def test_response_kernel_matches_independent_quadrature(self):
        m=self.model
        for t in [5,12,14,24,36,60]:
            total=0.
            for lo,hi,rate in m.windows:
                upper=min(t,hi)
                if upper<=lo:continue
                points=[t-d for d in m.dor_times if lo<t-d<upper]
                total+=rate*quad(lambda u:float(m.S(t-u)),lo,upper,points=points,epsabs=1e-12)[0]
            self.assertAlmostEqual(float(m.R(t)),total,places=11)

    def test_response_mass_balance(self):
        m=self.model
        for t in [5.,18.,30.,44.,55.]:
            derivative=float((m.R(t+1e-5)-m.R(t-1e-5))/(2e-5))
            self.assertAlmostEqual(derivative,float(m.f(t)-m.E(t)),places=9)

    def test_full_support_bounds_cover_interior_and_both_hazard_sides(self):
        m=self.model
        for row in m.feasibility_bounds():
            self.assertGreater(min(row[k] for k in ['C_lower','G_C_lower','C_M_lower']),0)
            t=np.linspace(row['start'],np.nextafter(row['stop'],row['start']),5)
            self.assertTrue(np.all(m.C(t)>=row['C_lower']-1e-12))
            self.assertTrue(np.all(m.lam(t)*m.PF(t)-m.E(t)>=row['G_C_lower']-1e-12))

    def test_competing_clocks_and_eligibility_mass(self):
        m=self.model;c=self.clocks;g=c['grid']
        np.testing.assert_allclose(c['C_M']+c['C_U'],m.C(g),atol=1e-14)
        early=g<=2
        np.testing.assert_allclose(c['H_gamma'][early],m.rates[0]['lambda']*g[early],atol=2e-11)
        np.testing.assert_allclose(c['C_M'][early],m.m*m.PF(g[early]),atol=2e-11)
        self.assertTrue(np.all(np.diff(c['K_M'])>0))

    def test_joint_paths_reproducibility_eligibility_and_event_end(self):
        a=joint.simulate_age_clock(476,np.random.default_rng(42),self.model,self.clocks)
        b=joint.simulate_age_clock(476,np.random.default_rng(42),self.model,self.clocks)
        for key in a:np.testing.assert_array_equal(a[key],b[key])
        self.assertEqual(a['measurable'].sum(),443)
        self.assertFalse(np.any(a['response']&~a['measurable']))
        r=a['response']&np.isfinite(a['pfs'])
        np.testing.assert_allclose(a['pfs'][r],a['onset'][r]+a['duration'][r],atol=1e-12)
        np.testing.assert_allclose(joint.restricted_times(a,60).sum(axis=1),60,atol=1e-12)

    def test_transport_extrema_against_exhaustive_feasible_matchings(self):
        p=np.array([1.,3.,6.,9.,np.inf]);d=np.array([4.,np.inf,7.,12.,np.inf]);r=np.array([True,False,True,False,False])
        scores=[]
        for perm in set(itertools.permutations(d)):
            candidate=np.array(perm)
            if np.all(candidate>=p):scores.append(int((r&np.isfinite(candidate)).sum()))
        for priority,expected in [(True,max(scores)),(False,min(scores))]:
            result=joint.restricted_death_transport(p,d,r,np.random.default_rng(3),priority)
            self.assertEqual(int((r&np.isfinite(result)).sum()),expected)
            np.testing.assert_array_equal(np.sort(result),np.sort(d))
            self.assertTrue(np.all(result>=p))

    def test_transport_preserves_aggregate_areas_and_changes_association(self):
        a=joint.simulate_age_clock(476,np.random.default_rng(314),self.model,self.clocks)
        macro=joint.metrics(a,self.config);deaths=[]
        for preference in [True,False]:
            d=joint.restricted_death_transport(a['pfs'],a['death'],a['response'],np.random.default_rng(77),preference)
            b=dict(a,death=d);joint.validate(b,self.config)
            met=joint.metrics(b,self.config);deaths.append(met['response_deaths_by_60'])
            for key in ['RM_R','RM_C','RM_P_accounting','RM_D','OS_60','PFS_60']:
                self.assertAlmostEqual(met[key],macro[key],places=11)
        self.assertGreater(deaths[0],deaths[1])

    def test_censoring_and_invalid_support(self):
        times=joint.inverse_clock(np.array([0.,.5,2.]),np.array([0.,1.]),np.array([0.,1.]))
        np.testing.assert_array_equal(times,[0.,.5,np.inf])
        with self.assertRaises(ValueError):
            joint.restricted_death_transport(np.array([4.]),np.array([3.]),np.array([True]),np.random.default_rng(1),True)
        a=joint.simulate_age_clock(476,np.random.default_rng(2),self.model,self.clocks)
        i=np.flatnonzero(a['response'])[0];a['measurable'][i]=False
        with self.assertRaises(ValueError):joint.validate(a,self.config)

    def test_km_ties_and_no_estimate_beyond_duration_support(self):
        km=joint.km_at(np.array([2.,2.,4.,5.]),np.array([1,0,1,0]),[0,2,4,6])
        self.assertEqual(km[0],1.)
        self.assertEqual(km[2],.75)
        self.assertEqual(km[4],.375)
        self.assertIsNone(km[6])

    def test_recorded_large_N_and_paired_cohort_checks(self):
        v=json.loads((ROOT/'reports/fixed_joint/verification.json').read_text())
        self.assertTrue(v['all_large_N_passed']);self.assertTrue(v['all_cohort_mean_checks_passed'])
        self.assertEqual(v['transport_pair_checks'],2000)
        self.assertFalse(v['DOR_KM_60_estimable'])
        self.assertLess(max(r['max_time_difference_months'] for r in v['inverse_refinement']),2e-5)


if __name__=='__main__':unittest.main()
```
