## Supplementary material for "Synthetic Longitudinal Cohorts From Aggregate PACIFIC Data: Nonidentifiability and Conditional Uncertainty": COMPLETE_CODE: DATA_DICTIONARY.md

# Datos y salidas de fase 4

## Entradas

`data/rates.csv` contiene las tasas puntuales del basal; `response_landmarks.csv`, recuentos y DOR; `published_survival.csv`, landmarks e IC. `parameter_draws/draws_*.csv` conserva cada sorteo aceptado original y sus identificadores. `diagnostics_*.json` conserva el condicionamiento de origen. PROVENANCE.json contiene fuentes y hashes. No hay IPD ni covarianzas añadidas.

## Auditoría paramétrica

`parameter_audit_all.csv` conserva familia, draw, intento original, estado, primer motivo, paso, valores en nodos, cotas de C/G/C_M y límite rho_cap. Los indicadores rho_*_compatible muestran soporte adicional de muerte directa, no probabilidades clínicas. Estados: certified, infeasible y unresolved. Una cota conservadora sin resolver no se cuenta como fallo clínico/matemático observado.

`parameter_estimands_all.csv` contiene áreas continuas y extrapolaciones de cada sorteo; `parameter_family_summaries.csv` separa source_accepted y joint_certified. Las unidades RM son meses por paciente aleatorizado; OS/PFS son proporciones. Los percentiles son rangos parciales condicionados, no IC.

## Cohortes y mecanismos

`structural_feasibility.csv` incluye los 14 escenarios y las restricciones que fallan. `structural_analytical.csv` contiene blancos deterministas, incluidos subgrupos supuestos. `structural_cohort_metrics.csv` contiene 250 réplicas por cada una de las 11 estructuras certificadas. `structural_large_N_checks.csv` distingue errores Monte Carlo de diferencias con datos publicados.

Los ejemplos `example_476_*.csv` tienen claves scenario_id, replicate_id, patient_id y synthetic=True. Los identificadores son virtuales y pueden repetirse entre escenarios; la clave completa incorpora escenario. Hay exactamente 443 etiquetas medibles por cohorte. response_documented significa respuesta bajo el proceso y los tiempos supuestos, no observación clínica recuperada. La respuesta biológica fuera del denominador sigue desconocida.

Los tiempos de inicio, PFS y muerte se miden desde aleatorización; dor_duration_latent_up_to_60 y dor_time_observed desde inicio de respuesta. PFS/muerte se exportan solo si ocurren dentro de calendario 60. La DOR latente auxiliar puede tener un fin después del horizonte de calendario; la vista observada sigue censurada. Un campo vacío no se convierte en evento ni en cero.

`direct_death_assumed` y `pfs_cause_assumed` son causas asignadas por escenario. `clinical_cause_identified` permanece False y `t_progression_observed` vacío. En muerte directa, muerte y primer evento PFS coinciden; si el paciente respondía, ese es también su evento DOR. Los cuatro tiempos R/C/P/D restringidos suman 60. La muerte directa tiene tiempo P=0; esto no es una reparación posterior sino una ruta del generador.

## Experimento anidado

`nested_candidate_plan.csv` conserva los 200 IDs seleccionados antes de simular, su estado y las semillas. `nested_analytic_truth.csv` contiene los centros condicionados a cada parámetro. `nested_cohort_metrics.csv` contiene 4.000 cohortes (20 por sorteo). `variance_decomposition.csv` separa patient_variance, parameter_variance y su suma condicional; los porcentajes excluyen incertidumbre estructural. patient_variance_estimate_MC_SE cuantifica precisión Monte Carlo aproximada de la componente estimada por réplicas. Las probabilidades de estructuras no se han inventado.

Los percentiles nested_predictive_* corresponden a medias/proporciones de cohortes virtuales bajo la mezcla parcial, no a IC de medias poblacionales. `nested_ANOVA_identity.csv` verifica sumas de cuadrados; la descomposición paramétrica utiliza centros analíticos para evitar confundir ruido interno con varianza entre parámetros.

## Censura y DOR

La censura de OS/PFS es administrativa a 60. La DOR observada tiene máximo seguimiento menor o igual a 58 porque las respuestas empiezan desde el mes 2. La verificación DOR a duración 60 usa un experimento auxiliar latente, no una KM observable a ese punto. No se extrapolan duraciones latentes mayores de 60 a fechas exactas.
