## Supplementary material for "Synthetic Longitudinal Cohorts From Aggregate PACIFIC Data: Nonidentifiability and Conditional Uncertainty": COMPLETE_CODE: EVIDENCE_AND_ASSUMPTIONS.md

# Registro de evidencia y supuestos

| Elemento | Categoría | Tratamiento |
|---|---|---|
| OS/PFS, recuentos 126/132, N=476 y medibles 443, DOR | Publicado | Copias y fuentes conservadas |
| Tasas lambda/mu | Identificables bajo topología y segmentación elegidas | No se interpretan como tasas clínicas separadas de progresión/mortalidad |
| Cinco familias de sorteos archivados | Distribuciones parciales construidas | Ya condicionadas; se vuelve a comprobar factibilidad conjunta |
| Independencia de landmarks, dependencia ORR y anidamiento | Supuestos de incertidumbre | No se conocen covarianzas ni solapamientos individuales reales |
| Inicio de respuesta 2/12/24 o alternativo | Supuesto estructural | No son cuantiles publicados de inicio |
| DOR condicional al inicio con eta | Sensibilidad estructural | Conserva mezcla DOR; curvas condicionales no observadas |
| Riesgo por elegibilidad con xi | Sensibilidad estructural | Mantiene flujo total sin imponer igualdad entre subgrupos |
| Fracción rho y función delta(t) de muerte directa | Sensibilidad estructural | No estimadas; soporte depende de familia y parámetros |
| Reparto 59/41 de varianza de RM respuesta | Resultado calculado condicionado | Solo basal y familia principal; no toda la incertidumbre clínica |
| Rangos predictivos y envolventes estructurales | Resultados diferentes | No se mezclan ni se llaman IC |
| Historias, causas asignadas y áreas | Resultados simulados/calculados | No IPD recuperados ni observaciones clínicas nuevas |

Fuentes agregadas: [Antonia 2017](https://doi.org/10.1056/NEJMoa1709937), [Spigel 2022](https://doi.org/10.1200/JCO.21.01308). La definición de evento DOR se conserva de la auditoría con el [registro del ensayo](https://www.clinicaltrialsregister.eu/ctr-search/trial/2014-000336-42/results). Censura no es fin de respuesta. No se han inventado IC DOR ni una matriz de covarianza.

Las curvas y causas de los escenarios son hipótesis, no hallazgos observados del ensayo. La factibilidad no demuestra realismo individual. No se estiman efectos causales, necesidades asistenciales ni gemelos digitales individuales validados. El basal y los paquetes de medRxiv y fases anteriores permanecen congelados.
