## Supplementary material for "Synthetic Longitudinal Cohorts From Aggregate PACIFIC Data: Nonidentifiability and Conditional Uncertainty": COMPLETE_CODE: PHASE5_HANDOFF.md

# Entrada a fase 5

La extensión dispone de inventario, basal reproducido, simulador de supervivencia, acoplamiento respuesta/supervivencia, mecanismos retrospectivos de contraste, y fase 4 de incertidumbre parcial y sensibilidad estructural.

La siguiente entrega debe integrar un informe científico o propuesta de segundo manuscrito: problema de no identificabilidad, procedencia de agregados, construcción matemática, verificación, resultados de cohortes y límites. No debe reabrir el preprint basal ni añadirle resultados sin revisión científica explícita.

Los mensajes que deben preservarse son: reproducir marginales no identifica trayectorias; incertidumbre de parámetros, variación de pacientes y estructura son cantidades distintas; causas de muerte/progresión y riesgos por subgrupo son supuestos cuando faltan datos; rangos predictivos no son IC de medias poblacionales; las invariancias construidas no son validación independiente de robustez.

Las limitaciones pendientes incluyen covarianzas de resúmenes desconocidas, IC DOR ausentes, fechas de inicio no observadas, dependencia parcial no exhaustiva, falta de reglas reales de visitas/censura, y ausencia de validación individual externa. No presentar el simulador como evidencia clínica adicional o gemelo digital validado. La descomposición anidada se ha ejecutado en una familia y estructura; otros modelos no heredan automáticamente sus porcentajes.
