## Supplementary material for "Synthetic Longitudinal Cohorts From Aggregate PACIFIC Data: Nonidentifiability and Conditional Uncertainty": COMPLETE_CODE: README.md

# MARKOV–PACIFIC — fase 4: incertidumbre y no identificabilidad

Análisis independiente ejecutado el 14 de diciembre de 2026. **No modifica el preprint basal ni los paquetes de las fases anteriores.** Lea `reports/phase4/REPORT_ES.md`.

## Reproducción

Python 3.12.16 y dependencias congeladas en `requirements-lock.txt`. Desde esta carpeta:

```sh
python -m venv .venv
.venv/bin/python -m pip install -r requirements-lock.txt
.venv/bin/python src/run_parameter_audit.py
.venv/bin/python src/run_structures.py
.venv/bin/python src/run_nested.py
.venv/bin/python src/verify_phase4.py
.venv/bin/python -m unittest discover -s tests -v
.venv/bin/python src/build_report.py
```

La auditoría se ejecuta antes del experimento anidado. Los resultados se suministran para inspección sin instalación; los tests que leen resultados necesitan esos archivos o la ejecución previa. El cálculo usa solo las copias locales de datos y código. Los campos source de PROVENANCE.json son registro del origen, no dependencias de ejecución externas.

La configuración documenta una especificación científica congelada: horizonte 60, N=476 y 443 elegibles. No es un editor general de modelos. Cambiar supuestos requiere revisar conjuntamente referencias, ecuaciones, generadores y pruebas. Los tamaños, semillas, tolerancias y escenarios están registrados antes de ejecutar. Una ejecución vuelve a generar los resultados de phase4 en esta copia.

## Qué se ha ejecutado

- Re-auditoría de 15.000 sorteos de cinco familias parciales archivadas, conservando aceptaciones, fallos y casos sin resolver por separado.
- 14 configuraciones estructurales: 11 certificadas y 3 inviables bajo sus restricciones. Cada configuración certificada usa 476.000 individuos de convergencia y 250 cohortes de 476.
- Experimento anidado principal: 200 sorteos elegidos sin reemplazo y 20 cohortes por sorteo, 4.000 cohortes.
- Verificación independiente de calibración y áreas mediante exponenciales matriciales en todos los sorteos; auditoría de 5.712 historias de ejemplo y 6.750 resúmenes de cohortes.
- 15 tests, incluidos átomos, DOR–inicio, ruta de muerte directa, inversión estable, factibilidad y descomposición de varianza.

## Interpretación

La descomposición de varianza es condicional al basal y a la familia parcial principal, no una descomposición de toda la incertidumbre clínica. Los rangos predictivos de cohortes no son IC de la media poblacional. Las estructuras no reciben probabilidades ni se mezclan para producir un intervalo global.

ρ es una fracción asumida del flujo de muertes que ocurre directamente desde PF; ξ multiplica el riesgo del grupo fuera del denominador medible; η altera la dependencia DOR–inicio preservando la mezcla marginal DOR. No son parámetros clínicos estimados. El límite de ρ y los rechazos dependen de la familia de construcción y de los parámetros. Los nuevos escenarios se generan prospectivamente con relojes; no se reordenan tiempos para reparar incoherencias.

Las celdas vacías de eventos son no aplicables o posteriores al horizonte no generados, según el contexto. Una muerte directa termina PFS/DOR según la construcción, y su causa queda etiquetada como supuesta. La progresión clínica observada no se fabrica. Los 33 fuera del denominador no reciben respuesta documentada, sin establecer ausencia de respuesta biológica.

Consulte `TECHNICAL_METHODS.md`, `DATA_DICTIONARY.md` y `EVIDENCE_AND_ASSUMPTIONS.md`. La fase 5 tiene una propuesta de alcance en `PHASE5_HANDOFF.md`. `SHA256SUMS.csv` cubre el paquete. No se ha asignado DOI ni nueva licencia de distribución pública.
