## Supplementary material for "Synthetic Longitudinal Cohorts From Aggregate PACIFIC Data: Nonidentifiability and Conditional Uncertainty": COMPLETE_CODE: TECHNICAL_METHODS.md

# Métodos técnicos de fase 4

## Fuente de la incertidumbre paramétrica

Se usan los sorteos aceptados y congelados de la revisión del preprint. Las familias son nested_jeffreys, common_quantile, overlap_100, independent_ordered y nested_marginal_only. Las cuatro primeras ya exigían compatibilidad de flujo; la última solo ocupaciones. Su distribución ya está condicionada por esas reglas. No se interpreta como posterior calibrada ni se inventa una matriz de covarianza.

Cada sorteo se vuelve a evaluar con convolución continua de respuesta y exige C≥0, G_C≥0 y masa elegible C_M≥0. Se conservan primer motivo de fallo, márgenes y paso de certificación. Las cotas se refinan de 0,05 a 0,005, 0,0005 y 0,00005 meses cuando es necesario. Inviabilidad observada y falta de resolución de una cota son estados distintos. No se modifica un sorteo para hacerlo viable.

## Cotas de factibilidad

Para una ventana de inicio [a,b] de densidad q, R_i(t)=q[A(t−a)−A(t−b)], con argumentos negativos sustituidos por cero y A integral de la supervivencia DOR condicional elegida. En [l,r], la monotonía de A y S da cotas inferiores/superiores de R y una cota superior E_i≤q[S(l−b)−S(r−a)]. Para átomos se usa su supervivencia y el máximo de su flujo entre nudos de hazard. Todos los nudos de calendario, inicio y duración se incorporan a la partición.

PF es decreciente. Con sus cotas y las de R/E se acotan C, G_C y gamma=G_C/C. Una cota inferior de la integral de gamma da una cota superior de C_U=(33/476)exp(−ξ∫gamma). Se exige C_M=C−C_U>0 y G_C−ξ gamma C_U≥0. Esta última condición evita un riesgo negativo en los elegibles. Las cotas son conservadoras y se evalúan numéricamente con márgenes explícitos.

## Dependencia DOR–inicio que conserva la DOR marginal

Sea w=126/132 y S(v) la curva DOR. Se construye:

```text
S_early(v) = S(v) + η(1−w) S(v)[1−S(v)]
S_late(v)  = S(v) − η w S(v)[1−S(v)]
w S_early + (1−w) S_late = S
```

Los escenarios usan η=±0,75. Las curvas condicionales son monótonas y válidas en el soporte de duración 0–60. El coeficiente c de S+cS(1−S) satisface |c|≤1; su flujo es hS(1+c−2cS), no negativo. La integral condicional se obtiene de A+c(A−A_2), donde A_2 integra S². La distribución conjunta inicio/DOR cambia y R(t) puede cambiar aun conservando la mezcla marginal.

Para muestrear duración se invierte la supervivencia condicional de manera estable. Con E~Exp(1), loss=−expm1(−E), z=1−S y

```text
z = 2 loss / [1−c + sqrt((1−c)^2 + 4c loss)]
H_base = −log1p(−z)
```

Se incluyen los límites c=0, c=1 y duración cero/60. Si la duración excede 60, se registra como superior a 60, sin asignar un evento exacto. Los tests detectaron y permitieron corregir una pérdida de precisión de la primera inversa en duración cero; se repitieron los experimentos afectados con las mismas semillas. No se cambió una semilla para obtener concordancia.

## Inicio con masa puntual

En un átomo de masa w en u se exige w<C_M(u−), y C_M(u+)=C_M(u−)−w. La supervivencia del primer evento en C_M tiene reloj K_M=−log[C_M/(443/476)] con un salto. Los presupuestos exponenciales dentro del salto generan respuesta exactamente en u. La masa puntual no se convierte en una tasa infinita ni se aproxima por una probabilidad de celda. La integral temporal no añade media celda en un salto, a diferencia de una regla trapezoidal de malla sobre una función de ocupación discontinua.

## Elegibilidad

Con gamma=G_C/C, se fija gamma_U=ξ gamma. Entonces C_U=(33/476)exp(−ξ∫gamma), C_M=C−C_U y gamma_M=(G_C−gamma_U C_U)/C_M. La entrada a respuesta entre elegibles tiene riesgo f/C_M. Los valores ξ=0,5 y 2 son sensibilidades; no son riesgos relativos medidos entre subgrupos, pues el riesgo de C_M también se compensa. No se obliga a igualdad de supervivencia por elegibilidad.

## Muerte directa conservando las curvas de supervivencia

Sea PF_0,P_0 y lambda_0,mu_0 el basal. Elegimos un ρ constante y definimos:

```text
direct_death_flow(t) = ρ mu_0(t) P_0(t)
delta(t) = direct_death_flow(t) / PF_0(t)
PF_to_P_rate(t) = lambda_0(t) − delta(t)
P_to_D_rate(t) = (1−ρ) mu_0(t)
kappa(t) = direct_death_flow(t) / [lambda_0(t) PF_0(t)]
```

La dinámica conserva PF_0 y P_0: P'=[lambda_0 PF_0−ρ mu_0 P_0]−(1−ρ)mu_0 P_0=lambda_0 PF_0−mu_0 P_0. D también se conserva. La salida de C/R que constituye un primer evento PFS se enruta directamente a muerte con probabilidad kappa; en caso contrario entra en P y se simula un reloj con la tasa P_to_D. La muerte directa puede terminar una respuesta y coincide entonces con el evento DOR/PFS. El flujo directo acumulado es ρD_0(t), por construcción.

Es necesario kappa≤1. Dentro de cada intervalo de tasas constantes, P/PF satisface z'=lambda+(lambda−mu)z, cuya solución es monótona o constante; el máximo de mu P/(lambda PF) está en un extremo. Se comprueban ambos lados de los cambios de tasas. La cota de ρ corresponde a esta familia, no a todas las topologías posibles ni a una estimación clínica.

Los riesgos dependen de referencias poblacionales deterministas, no de los conteos de la cohorte realizada. Los individuos se generan con relojes independientes condicionados a su elegibilidad, con exactamente 443 etiquetas por cohorte. Esta construcción prospectiva se distingue de los transportes retrospectivos sin reemplazo de fase 3.

## Experimento anidado

Y es una media o proporción de cohorte. Se utilizan 200 sorteos candidatos de la familia principal y K=20 cohortes por sorteo. Las candidatas se seleccionan sin reemplazo antes de simular; un fallo no se sustituye. Se estima E_theta Var(Y|theta) mediante la media de varianzas internas. Var_theta E(Y|theta) se calcula sobre los 3.000 valores analíticos certificados de la familia empírica completa, con igual peso, cuando todas las candidatas seleccionadas se resuelven. La precisión de la primera componente depende del tamaño anidado. Se verifica por separado la identidad exacta de sumas de cuadrados ANOVA, sin confundir la varianza entre medias internas ruidosas con la componente paramétrica analítica.

Los rangos predictivos se calculan sobre las 4.000 cohortes anidadas y aproximan la mezcla con 200 sorteos. No son IC para PACIFIC. La descomposición se ejecuta solo en el basal y la familia principal; no se extrapolan sus porcentajes a otras familias o estructuras. Las sensibilidades estructurales no reciben probabilidades y no se suman como una tercera varianza aleatoria.

## Verificación

Los controles Monte Carlo usan alpha familiar 0,001, Bonferroni y varianzas por estratos de elegibilidad fijos; los controles condicionales binomiales se distinguen de aproximaciones normales. Las verificaciones de código incluyen cuadratura, balance de masa, inversión de DOR, átomos, causas supuestas, selección de sorteos, y una ODE independiente del generador directo. La lectura de exportaciones y la exponencial matricial aumentada contrastan todos los sorteos y áreas. Ninguna de estas comprobaciones establece realismo clínico individual.
