## Supplementary material for "Synthetic Longitudinal Cohorts From Aggregate PACIFIC Data: Nonidentifiability and Conditional Uncertainty": COMPLETE_CODE: test_phase4.py

```
import csv
import json
import sys
import unittest
from pathlib import Path
import numpy as np
from scipy.integrate import solve_ivp,quad

ROOT=Path(__file__).resolve().parents[1];sys.path.insert(0,str(ROOT/'src'))
import survival_engine as survival
from scenario_model import ScenarioModel,baseline_states,direct_cap
from feasibility import certify
from parameter_audit import exact_areas,rates_for
import joint_scenarios as joint


class Phase4Tests(unittest.TestCase):
    @classmethod
    def setUpClass(cls):
        cls.cfg=json.loads((ROOT/'configs/phase4.json').read_text())
        cls.rates=survival.load_rates(ROOT/'data/rates.csv')
        cls.scenarios={r['id']:r for r in json.loads((ROOT/'configs/scenarios.json').read_text())}

    def model(self,sid):return ScenarioModel(self.rates,ROOT/'data/response_landmarks.csv',self.cfg,self.scenarios[sid])

    def test_baseline_continuous_reference_and_mass_balance(self):
        m=self.model('baseline')
        self.assertAlmostEqual(m.restricted_R(),10.15759146965943,places=10)
        for t in [5,18,30,44,55]:
            derivative=float((m.R(t+1e-5)-m.R(t-1e-5))/(2e-5))
            self.assertAlmostEqual(derivative,float(m.f(t)-m.E(t)),places=9)

    def test_conditional_DOR_preserves_exact_pooled_curve(self):
        for sid in ['late_DOR_shorter','late_DOR_longer']:
            m=self.model(sid);v=np.linspace(0,60,1201)
            early=m.conditional_S(v,m.early_c);late=m.conditional_S(v,m.late_c)
            np.testing.assert_allclose((m.a*early+(m.b-m.a)*late)/m.b,m.S(v),atol=2e-15)
            self.assertTrue(np.all(np.diff(early)<=0));self.assertTrue(np.all(np.diff(late)<=0))
            self.assertGreater(float(np.min(early)),0);self.assertLessEqual(float(np.max(late)),1)
        self.assertNotEqual(self.model('late_DOR_shorter').restricted_R(),self.model('late_DOR_longer').restricted_R())

    def test_conditional_DOR_inverse_and_duration_horizon(self):
        for sid in ['baseline','late_DOR_shorter','late_DOR_longer']:
            m=self.model(sid)
            for c in [m.early_c,m.late_c]:
                v=np.array([0.,.1,12,24,48,59.9,60.])
                budget=-np.log(m.conditional_S(v,c))
                np.testing.assert_allclose(m.sample_duration(budget,c),v,atol=2e-11)
                self.assertTrue(np.isinf(m.sample_duration(np.array([budget[-1]+.01]),c)[0]))

    def test_atomic_onset_mass_and_eligibility_support(self):
        for sid in ['all_at_12','earliest_2','scheduled']:
            m=self.model(sid);clocks=m.clocks(.01)
            self.assertGreater(len(clocks['jumps']),0)
            p=joint.simulate(476,np.random.default_rng(42),m,clocks)
            allowed=np.array([u for u,_,_ in m.atoms])
            self.assertTrue(np.all(np.isin(p['onset'][p['response']],allowed)))
            self.assertFalse(np.any(p['response']&~p['eligible']))
            for u,lo,hi in clocks['jumps']:
                self.assertEqual(joint.inverse(np.array([(lo+hi)/2]),clocks['M_times'],clocks['K_M'])[0],u)

    def test_atomic_quadrature_does_not_add_half_grid_cell(self):
        m=self.model('all_at_12')
        self.assertAlmostEqual(m.restricted_R(),m.b*float(m.A(48)),places=10)
        self.assertAlmostEqual(m.restricted_R(),9.504665126331403,places=10)
        self.assertEqual(float(m.R(12,True)),0)
        self.assertAlmostEqual(float(m.R(12)),m.b,places=14)

    def test_both_sides_of_DOR_hazard_jump_for_atomic_response(self):
        m=self.model('all_at_12')
        self.assertAlmostEqual(float(m.E(24,True)),m.b*.811*m.dor_hazards[0],places=13)
        self.assertAlmostEqual(float(m.E(24)),m.b*.811*m.dor_hazards[1],places=13)

    def test_direct_death_cap_uses_calendar_sides(self):
        m=self.model('direct_death_50');cap=direct_cap(self.rates)
        self.assertAlmostEqual(cap['rho_cap'],.5246580115187333,places=12)
        self.assertEqual(cap['critical_calendar_side'],'24_right')
        t=np.unique(np.r_[np.linspace(0,60,6001),np.nextafter(12,0),12,np.nextafter(24,0),24])
        self.assertLessEqual(float(m.kappa(t).max()),1)
        self.assertGreater(float(self.model('stress_direct_death_75').kappa(t).max()),1)

    def test_direct_topology_preserves_baseline_OS_PFS_by_independent_ODE(self):
        m=self.model('direct_death_50');state=np.array([1.,0,0])
        for a,b in [(0,12),(12,24),(24,60)]:
            def rhs(t,y):
                t=np.nextafter(b,a) if t==b else t
                f,p,_=baseline_states(self.rates,t);lam=float(m.lam(t));mu=float(m.mu(t))
                delta=m.rho*mu*float(p/f)
                return [-lam*y[0],(lam-delta)*y[0]-(1-m.rho)*mu*y[1],delta*y[0]+(1-m.rho)*mu*y[1]]
            sol=solve_ivp(rhs,(a,b),state,rtol=2e-11,atol=1e-12,max_step=.1)
            state=sol.y[:,-1];expected=survival.analytical(self.rates,b)[0]
            np.testing.assert_allclose(state,expected,atol=2e-10,rtol=0)

    def test_direct_pathways_are_generated_not_clipped_or_sorted(self):
        m=self.model('direct_death_50');p=joint.simulate(476,np.random.default_rng(77),m,m.clocks(.01))
        self.assertGreater(p['direct'].sum(),0)
        np.testing.assert_array_equal(p['death'][p['direct']],p['pfs'][p['direct']])
        joint.validate(p,m)
        rows=list(joint.patient_rows(p,m,1))
        for r in rows:
            self.assertFalse(r['clinical_cause_identified'])
            self.assertIsNone(r['t_progression_observed'])

    def test_stress_scenarios_are_rejected_for_their_actual_constraint(self):
        expected={'stress_direct_death_75':'direct_death_fraction_exceeds_support_cap',
                  'stress_eligibility_x20':'negative_eligible_exit_at_origin',
                  'stress_all_at_48':'negative_residual_PFS_exit_flow'}
        for sid,reason in expected.items():
            m=self.model(sid);r=certify(m,[.05,.005],1e-10)
            self.assertEqual(r['status'],'infeasible');self.assertEqual(r['reason'],reason)
        self.assertGreater(certify(self.model('stress_all_at_48'),[.05])['min_point_C'],0)

    def test_eligibility_risk_sensitivity_preserves_total_mass(self):
        for sid in ['baseline','eligibility_half','eligibility_double']:
            m=self.model(sid);c=m.clocks(.01)
            np.testing.assert_allclose(c['C_M']+c['C_U'],m.C(c['grid']),atol=1e-14)
            self.assertGreater(c['C_M'].min(),0)
        self.assertNotEqual(self.model('eligibility_half').clocks(.01)['C_U'][-1],
                            self.model('eligibility_double').clocks(.01)['C_U'][-1])

    def test_vectorized_parameter_areas_match_independent_matrix_integrals(self):
        with (ROOT/'data/parameter_draws/draws_nested_jeffreys.csv').open() as f:rows=list(csv.DictReader(f))
        sample=[rows[i] for i in [0,17,100,999,2999]]
        same={f'{name}_{j}':.03 for name in ['lambda','mu'] for j in [1,2,3]};sample.append(same)
        areas,(pf,p)=exact_areas(sample)
        for i,row in enumerate(sample):
            expected,integral=survival.analytical(rates_for(row),60)
            np.testing.assert_allclose(areas[i],integral,atol=1e-10,rtol=0)
            np.testing.assert_allclose([pf[i],p[i]],expected[:2],atol=1e-12,rtol=0)

    def test_parameter_audit_and_source_conditioning_are_accounted_for(self):
        report=json.loads((ROOT/'reports/phase4/parameter_audit.json').read_text())
        self.assertEqual(report['archived_draws_checked'],15000)
        self.assertTrue(report['all_statuses_accounted_for'])
        principal=next(r for r in report['families'] if r['family']=='nested_jeffreys')
        self.assertEqual(principal['joint_certified'],3000)
        marginal=next(r for r in report['families'] if r['family']=='nested_marginal_only')
        self.assertEqual(marginal['joint_infeasible'],883)

    def test_structural_large_N_checks_and_cohort_means(self):
        r=json.loads((ROOT/'reports/phase4/structural_verification.json').read_text())
        self.assertEqual((r['certified'],r['infeasible'],r['unresolved']),(11,3,0))
        self.assertTrue(r['all_large_N_passed']);self.assertTrue(r['all_cohort_means_passed'])
        self.assertFalse(r['structural_probabilities_assigned'])

    def test_nested_variance_components_and_selection_plan(self):
        r=json.loads((ROOT/'reports/phase4/nested_verification.json').read_text())
        self.assertTrue(r['all_candidates_simulated']);self.assertTrue(r['failed_candidates_not_replaced'])
        self.assertTrue(r['all_mean_checks_passed']);self.assertTrue(r['all_ANOVA_identities_passed'])
        with (ROOT/'outputs/phase4/variance_decomposition.csv').open() as f:rows=list(csv.DictReader(f))
        for row in rows:
            self.assertAlmostEqual(float(row['total_predictive_variance']),float(row['patient_variance'])+float(row['parameter_variance']),places=12)
            self.assertAlmostEqual(float(row['patient_variance_percent'])+float(row['parameter_variance_percent']),100,places=10)


if __name__=='__main__':unittest.main()
```
