## Supplementary figures and images for "Synthetic Longitudinal Cohorts From Aggregate PACIFIC Data: Nonidentifiability and Conditional Uncertainty"

### cohort_survival.png

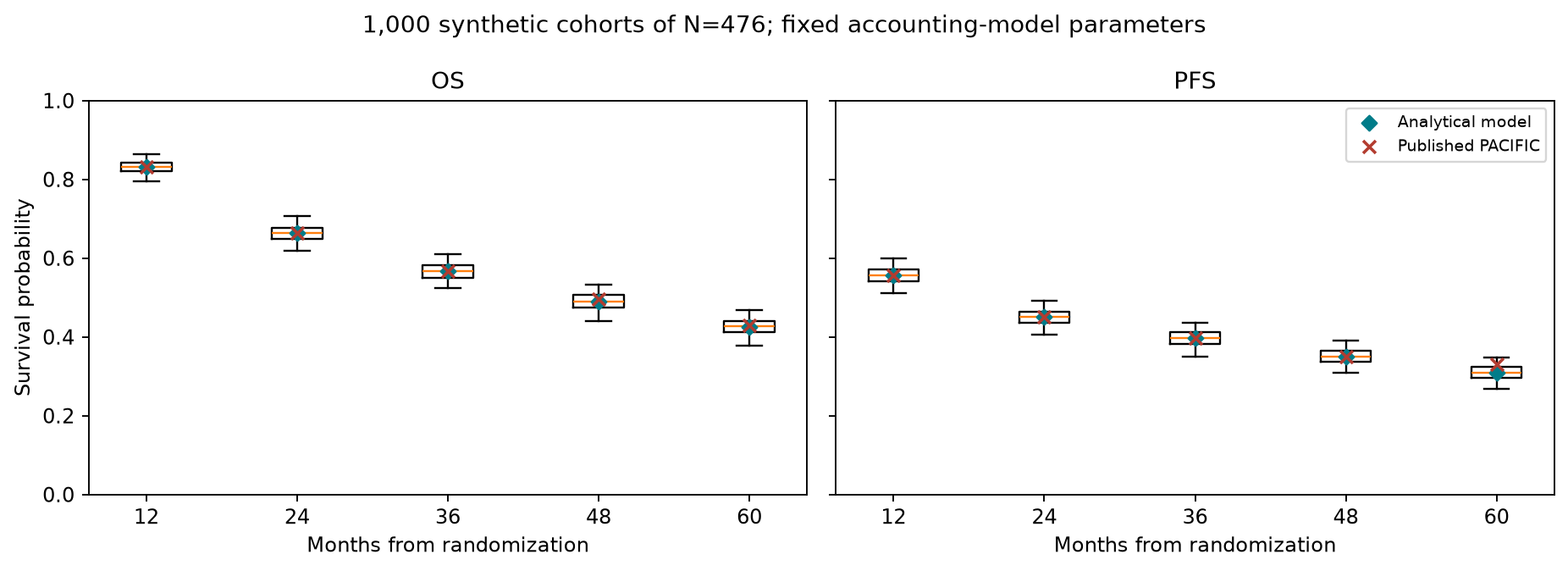

### figure_1_nonidentifiability.pdf

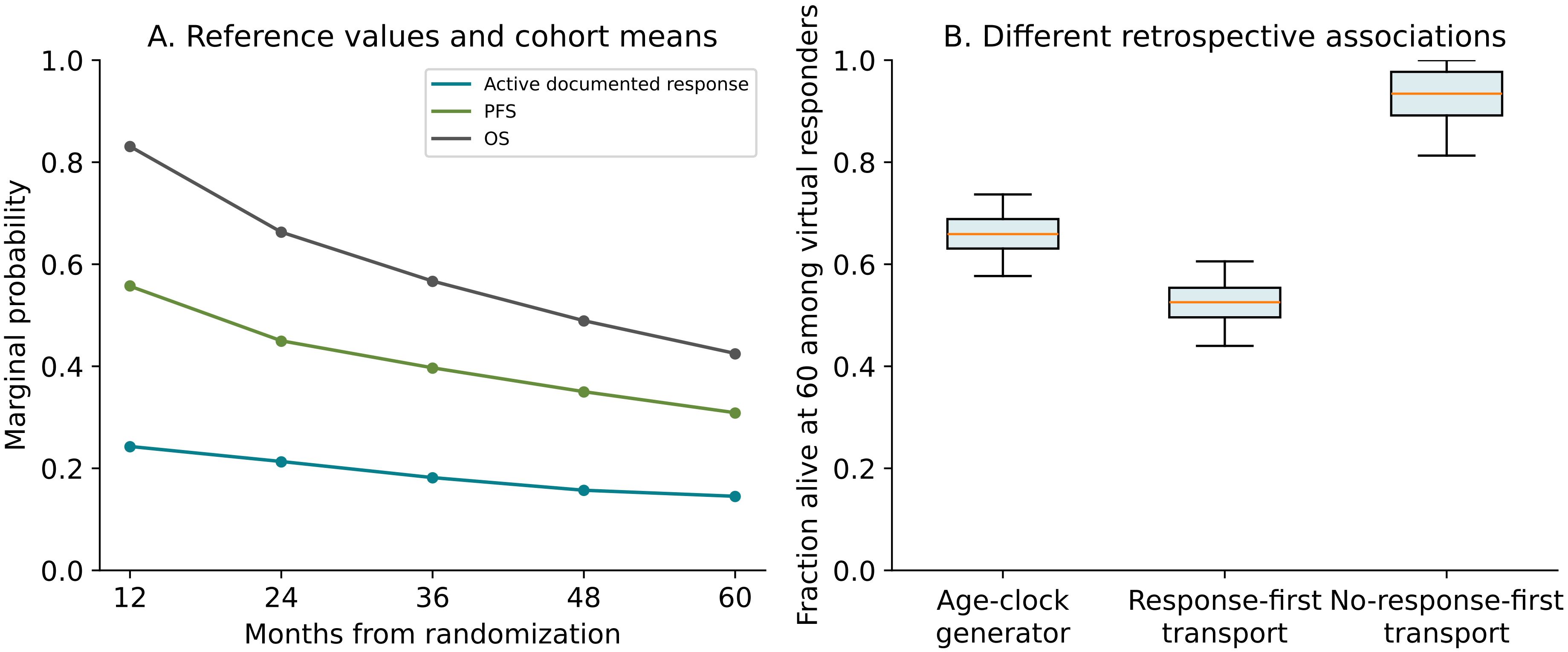

A. Reference values and cohort means
Marginal probability
1.0
0.8
0.6
0.4
0.2
0.0
12
24
36
48
60
Months from randomization
Active documented response
PFS
OS
B. Different retrospective associations
Fraction alive at 60 among virtual responders
1.0
0.8
0.6
0.4
0.2
0.0
Age-clock generator
Response-first transport
No-response-first transport

### figure_1_nonidentifiability.png

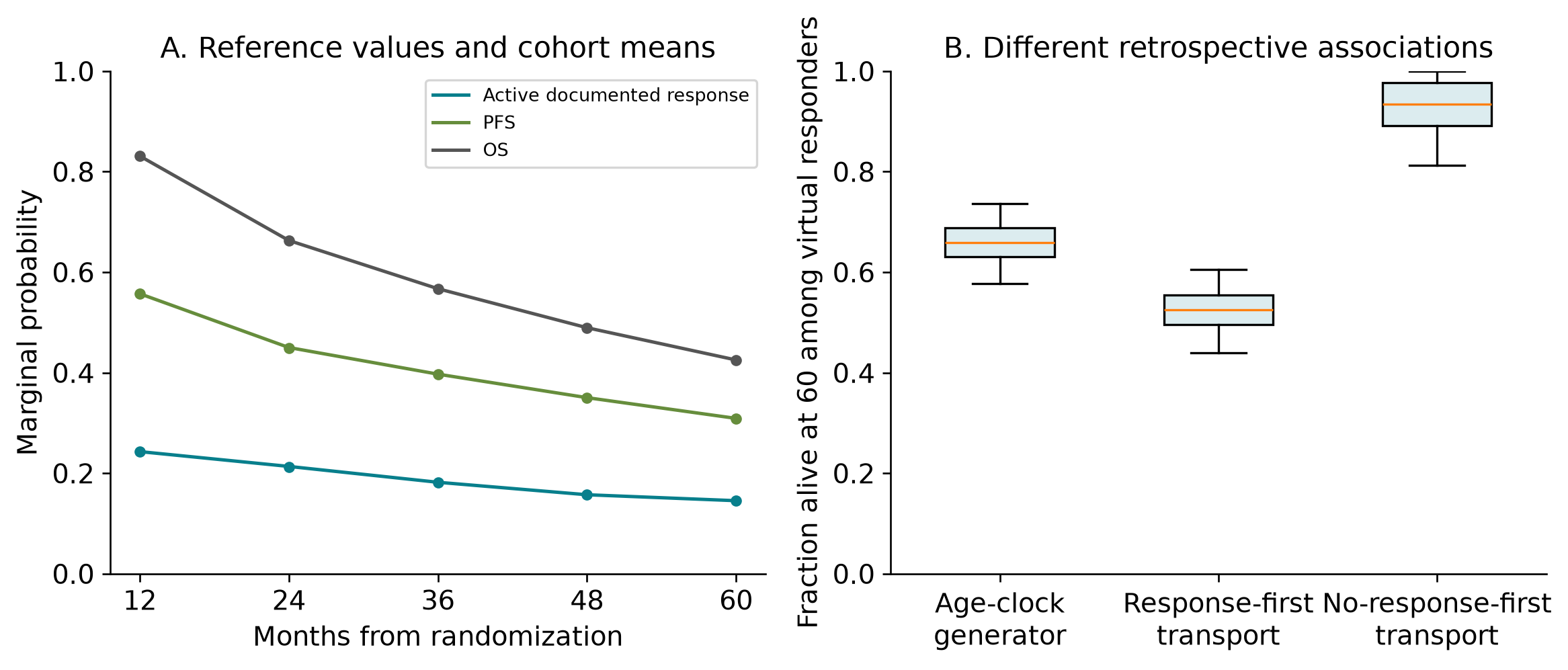

### figure_1_survival.pdf

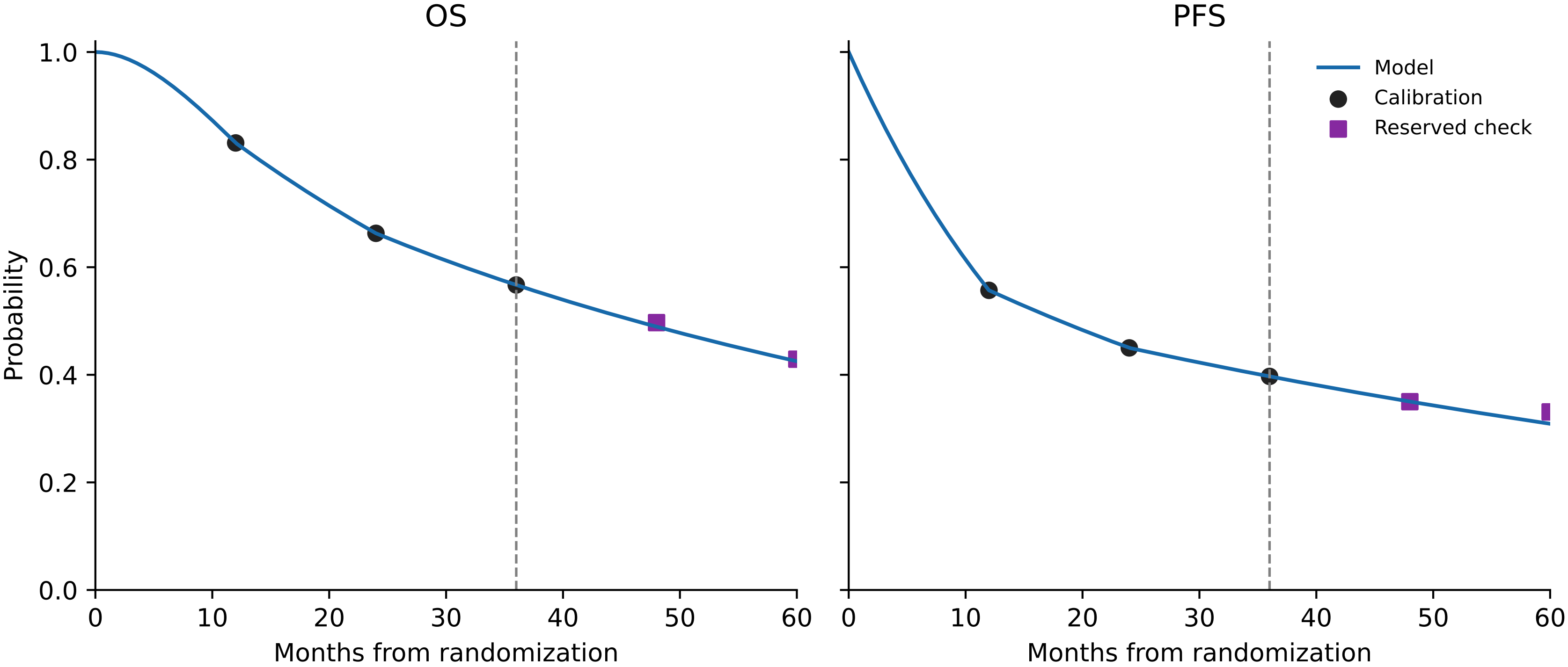

OS
Probability
1.0
0.8
0.6
0.4
0.2
0.0
0
10
20
30
40
50
60
Months from randomization
PFS
Model
Calibration
Reserved check
0
10
20
30
40
50
60
Months from randomization

### figure_1_survival.png

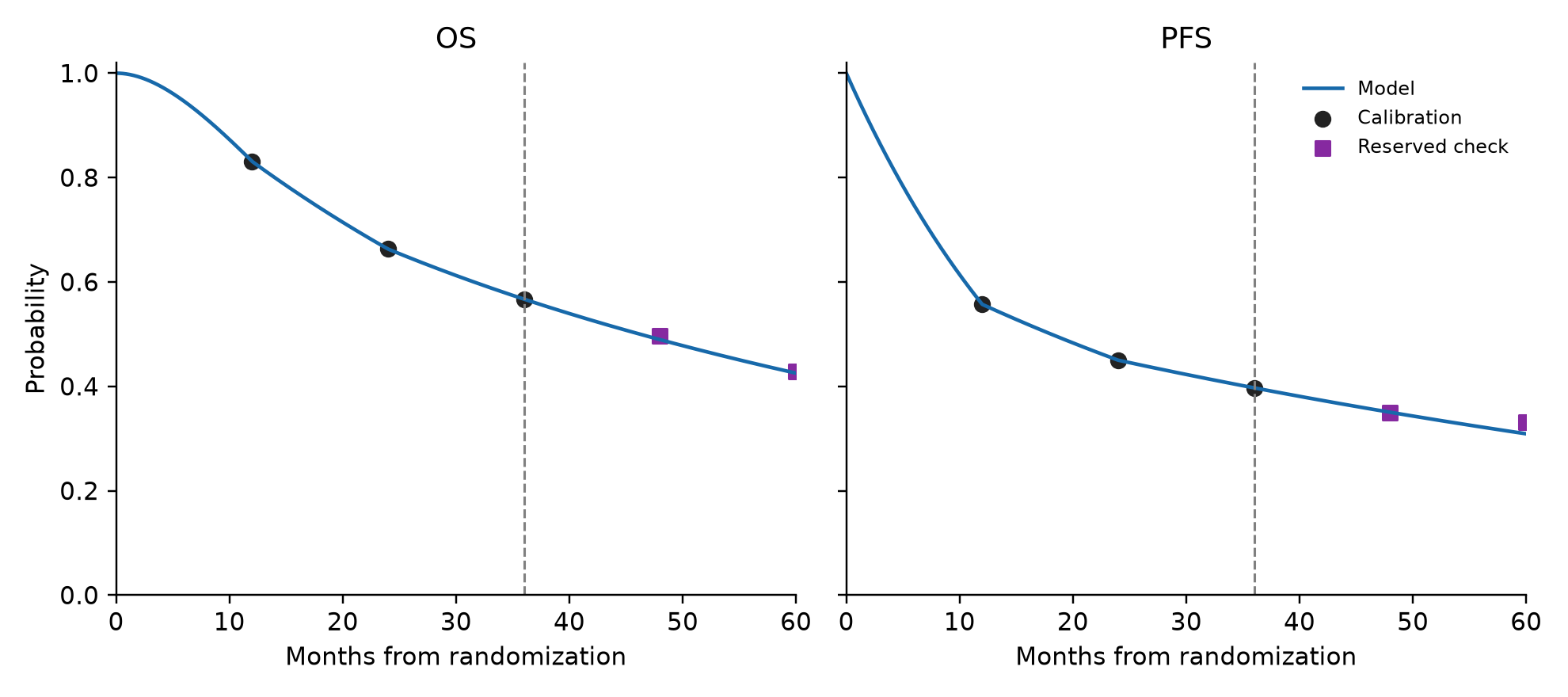

### figure_2_occupancy.pdf

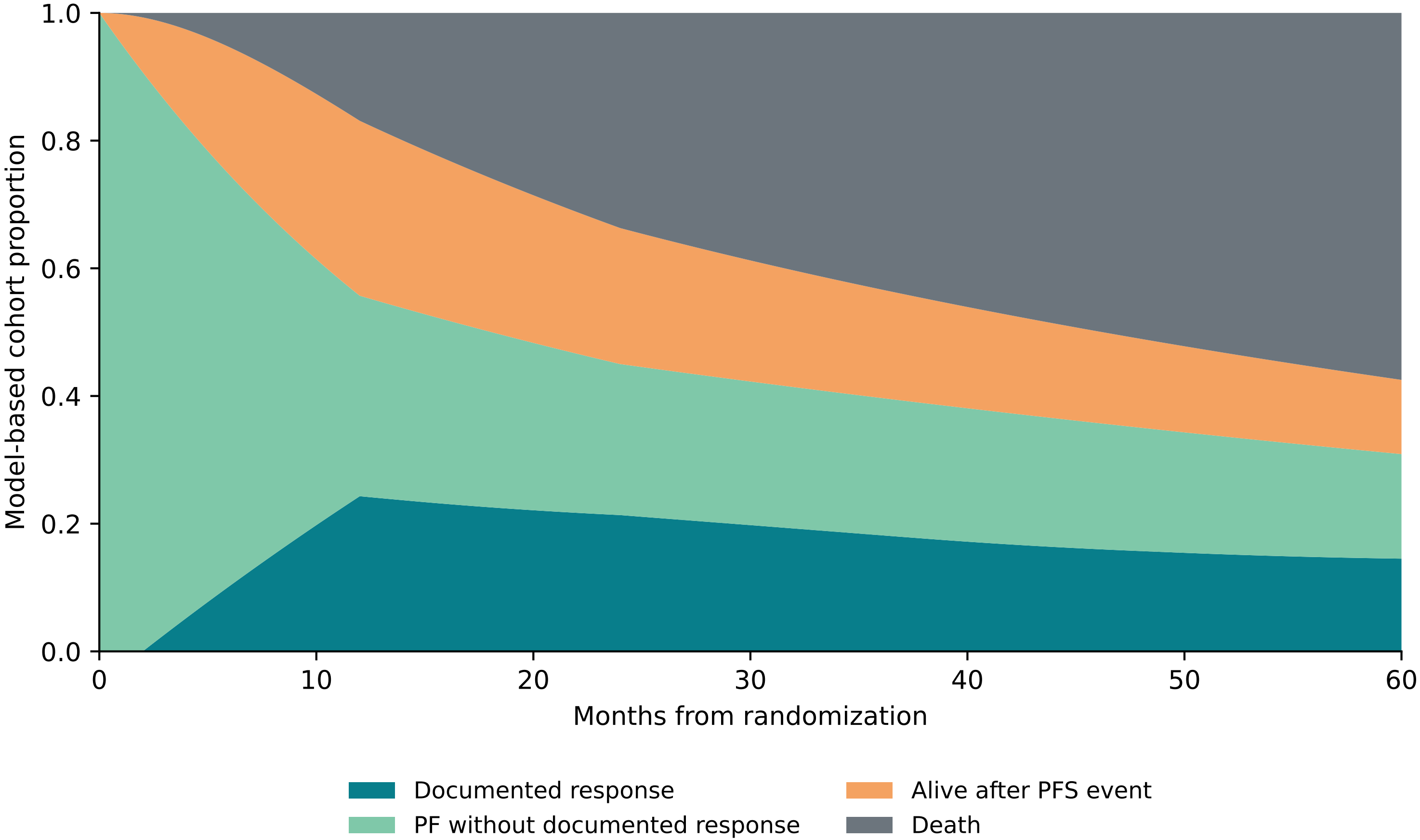

Model-based cohort proportion
1.0
0.8
0.6
0.4
0.2
0.0
0
10
20
30
40
50
60
Months from randomization
Documented response
PF without documented response
Alive after PFS event
Death

### figure_2_occupancy.png

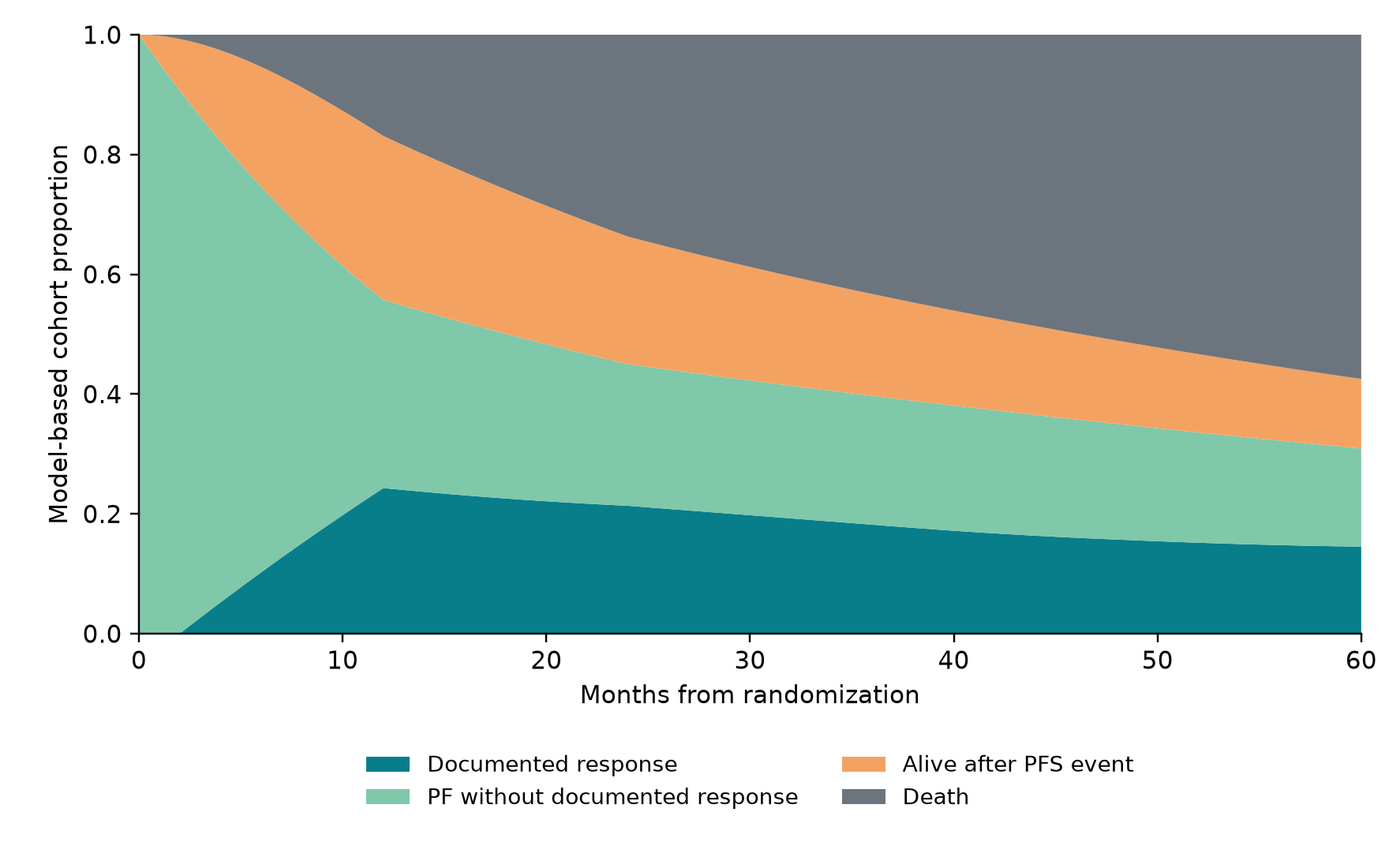

### figure_2_uncertainty.pdf

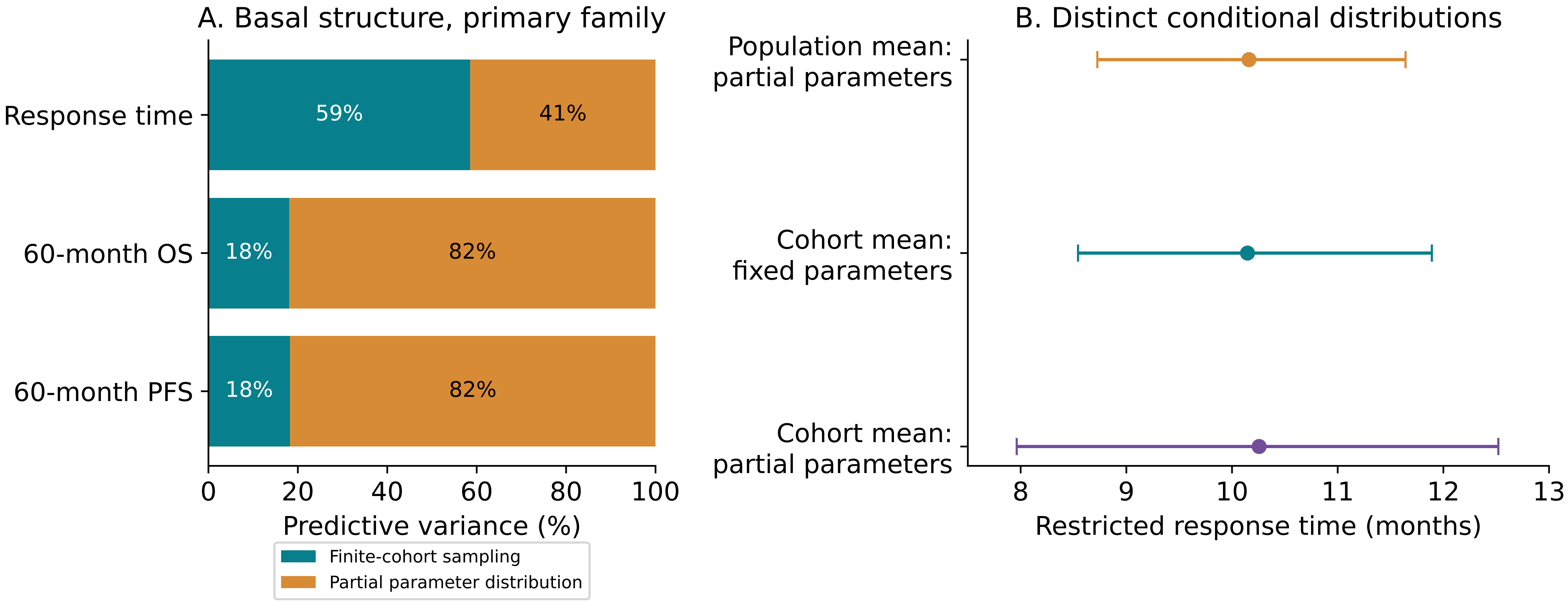

A. Basal structure, primary family
Response time
60-month OS
60-month PFS
59%
41%
18%
82%
18%
82%
0 20 40 60 80 100
Predictive variance (%)
Finite-cohort sampling
Partial parameter distribution
B. Distinct conditional distributions
Population mean:
partial parameters
Cohort mean:
fixed parameters
Cohort mean:
partial parameters
8 9 10 11 12 13
Restricted response time (months)

### figure_2_uncertainty.png

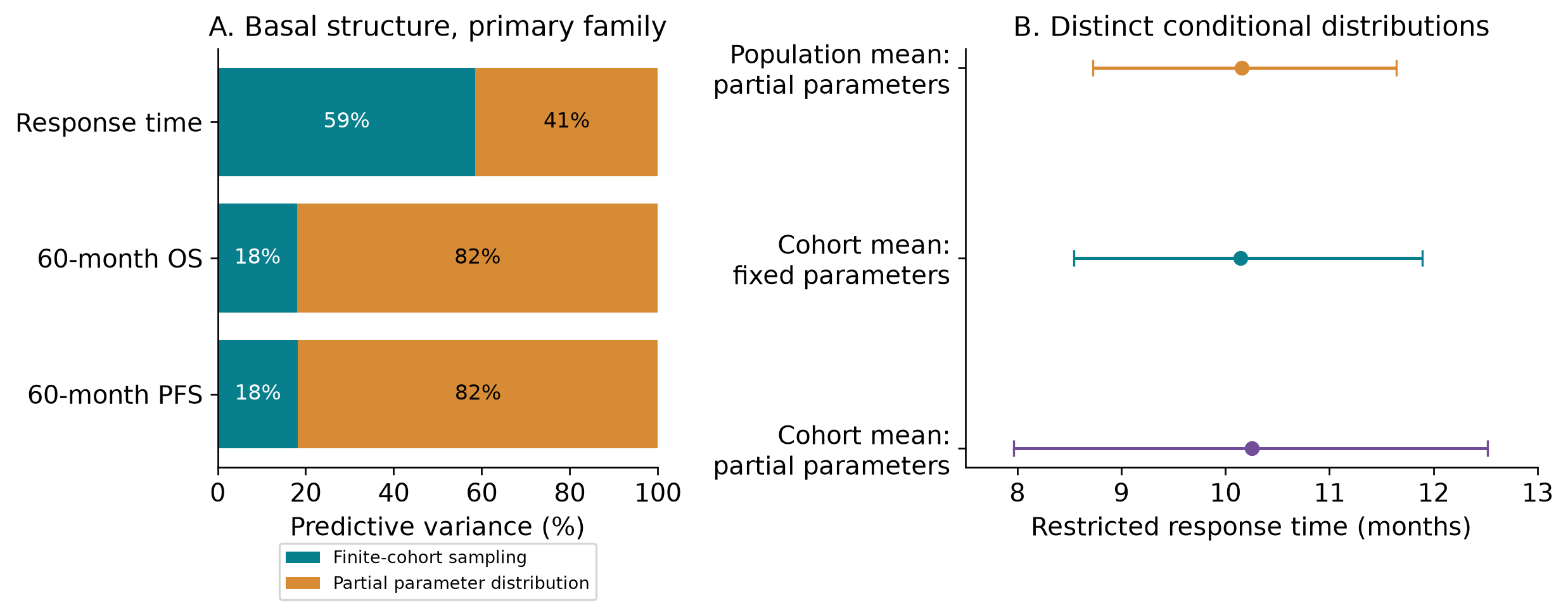

### figure_3_structures.pdf

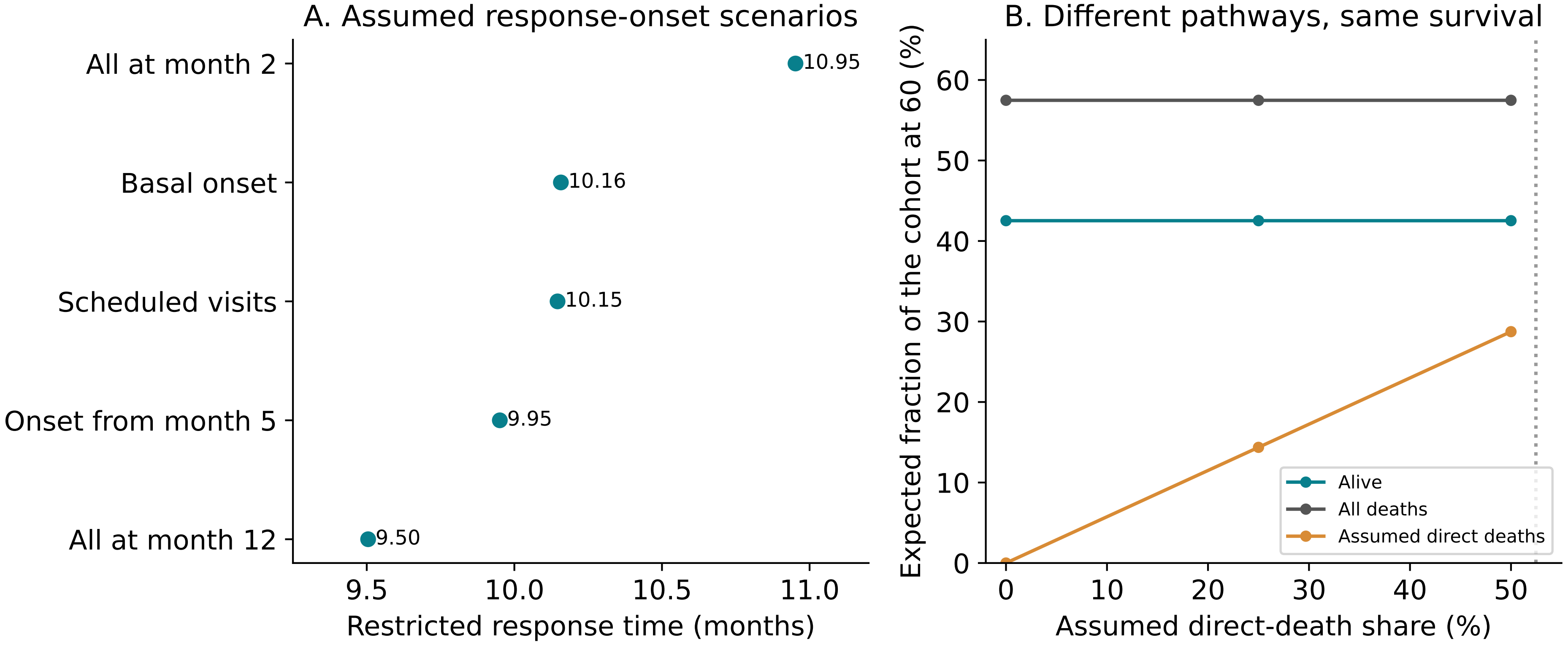

A. Assumed response-onset scenarios
All at month 2
Basal onset
Scheduled visits
Onset from month 5
All at month 12
10.95
10.16
10.15
9.95
9.50
9.5
10.0
10.5
11.0
Restricted response time (months)
B. Different pathways, same survival
Expected fraction of the cohort at 60 (%)
60
50
40
30
20
10
0
0
10
20
30
40
50
Assumed direct-death share (%)
Alive
All deaths
Assumed direct deaths

### figure_3_structures.png

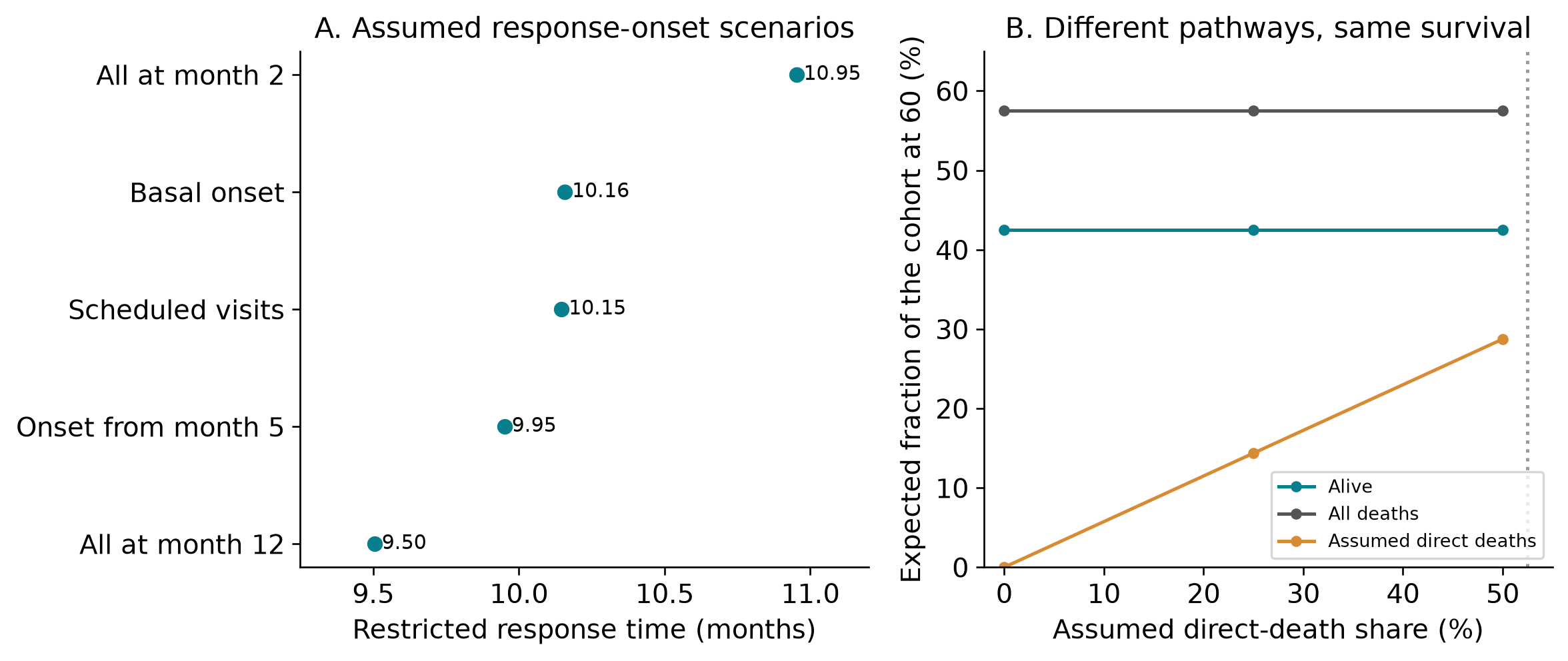

### figure_S1_dependence.pdf

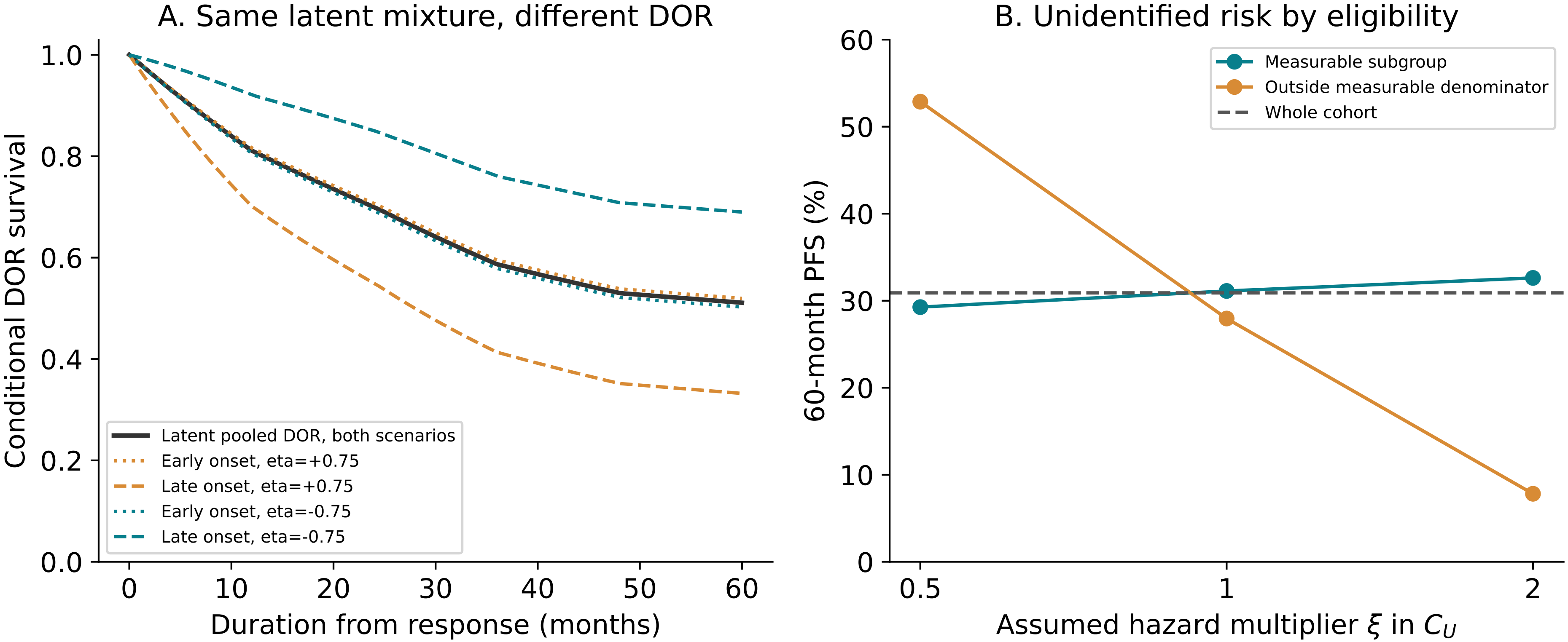

A. Same latent mixture, different DOR
Conditional DOR survival
1.0
0.8
0.6
0.4
0.2
0.0
Latent pooled DOR, both scenarios
Early onset, eta=+0.75
Late onset, eta=+0.75
Early onset, eta=-0.75
Late onset, eta=-0.75
0 10 20 30 40 50 60
Duration from response (months)
B. Unidentified risk by eligibility
60-month PFS (%)
60
50
40
30
20
10
0
Measurable subgroup
Outside measurable denominator
Whole cohort
0.5 1 2
Assumed hazard multiplier $\xi$ in $C_U$

### figure_S1_dependence.png

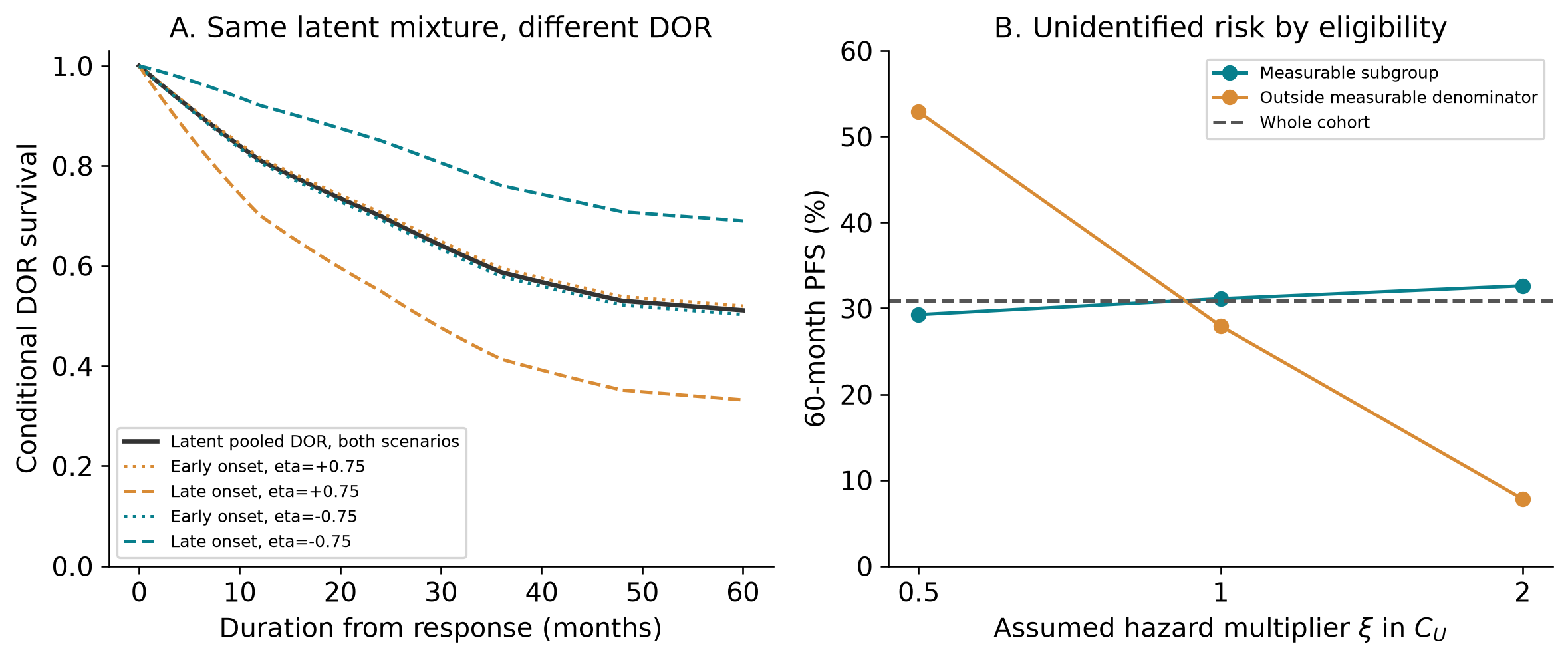

### figure_S1_structure.pdf

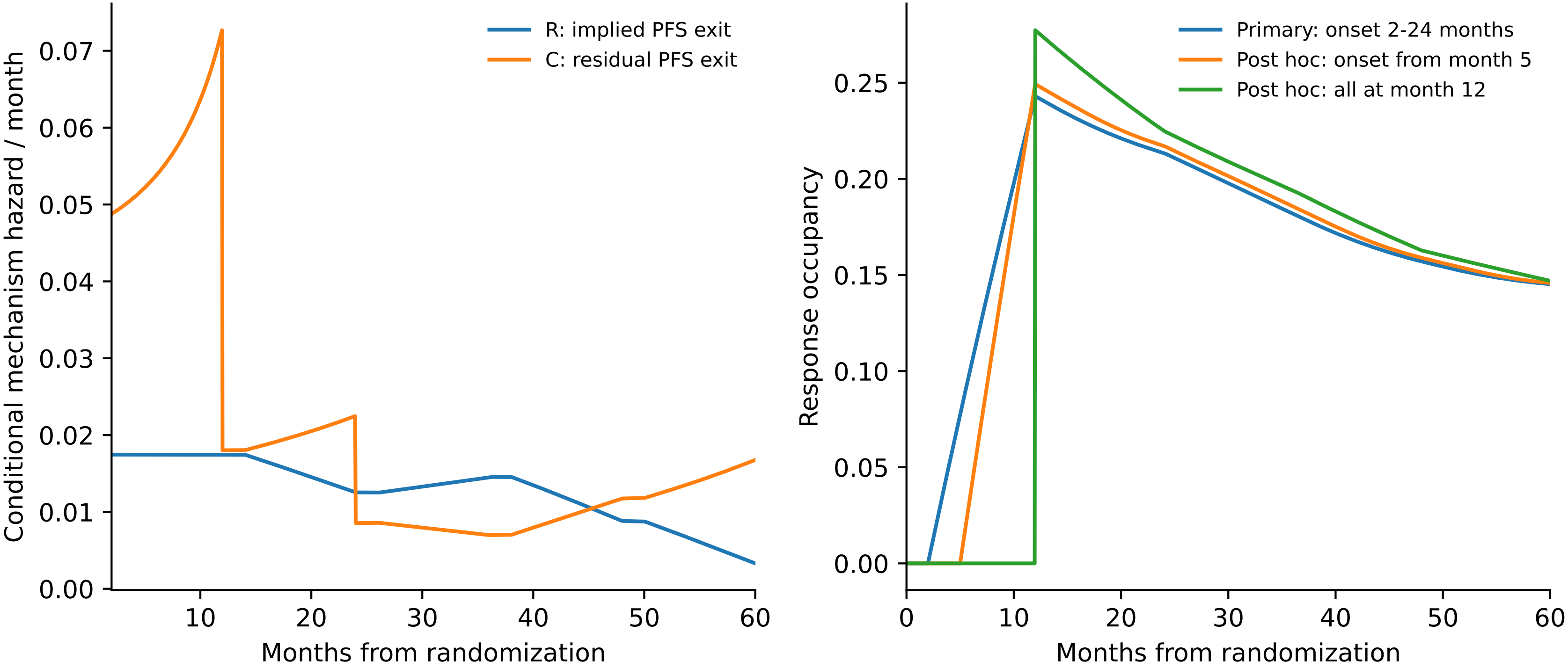

Conditional mechanism hazard / month
0.00
0.01
0.02
0.03
0.04
0.05
0.06
0.07
10
20
30
40
50
60
Months from randomization
R: implied PFS exit
C: residual PFS exit
Response occupancy
0.00
0.05
0.10
0.15
0.20
0.25
0
10
20
30
40
50
60
Months from randomization
Primary: onset 2-24 months
Post hoc: onset from month 5
Post hoc: all at month 12

### figure_S1_structure.png

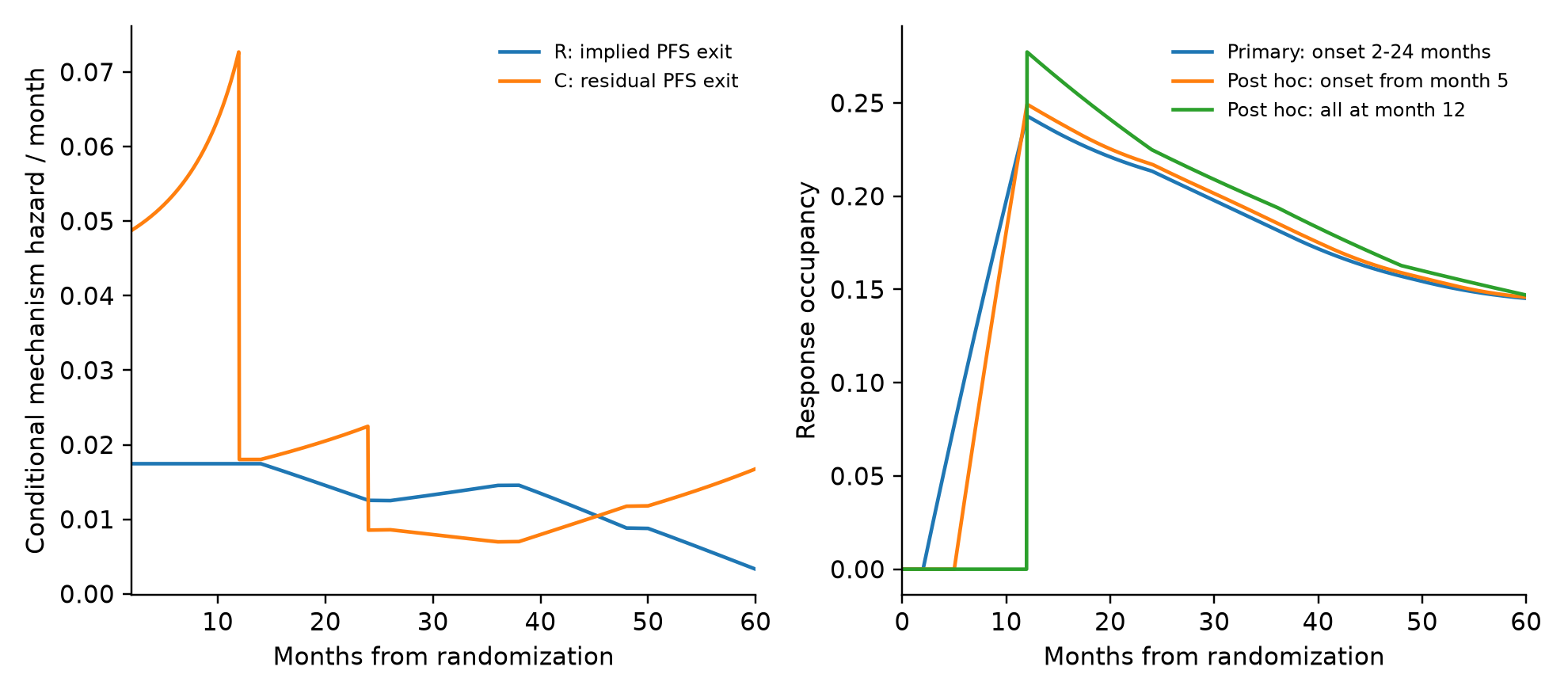

### figure_S2_uncertainty.pdf

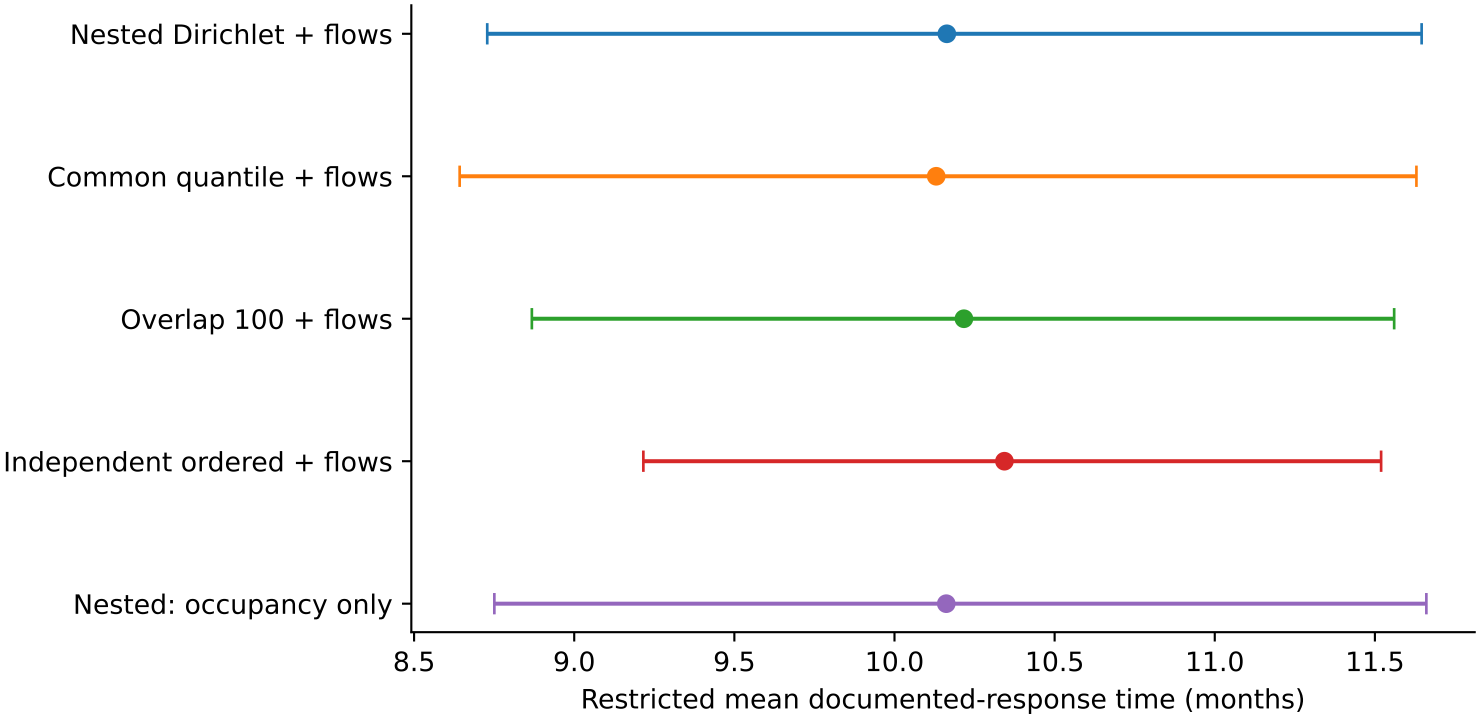

Nested Dirichlet + flows
Common quantile + flows
Overlap 100 + flows
Independent ordered + flows
Nested: occupancy only
8.5
9.0
9.5
10.0
10.5
11.0
11.5
Restricted mean documented-response time (months)

### figure_S2_uncertainty.png

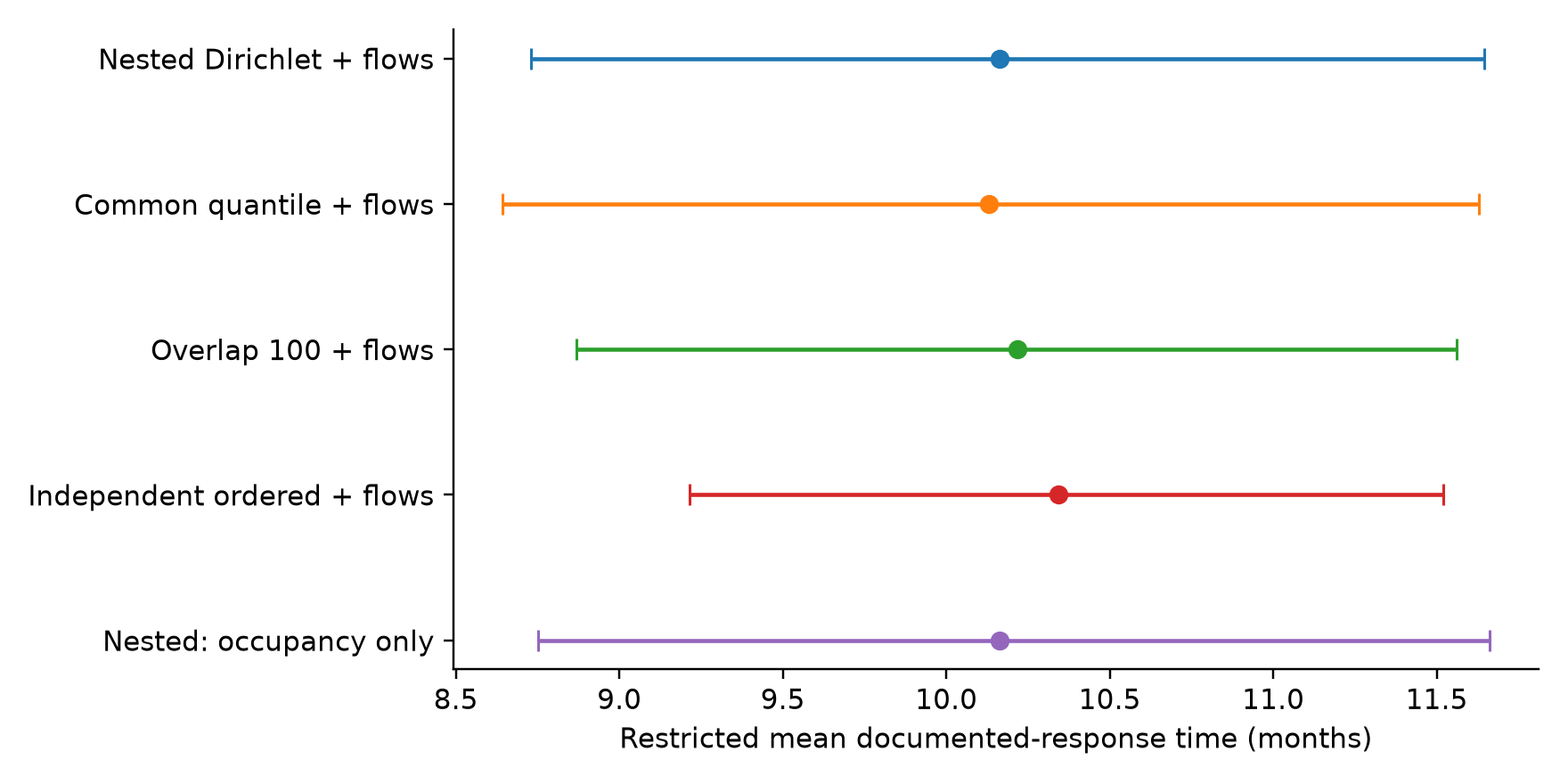

### joint_comparison.png

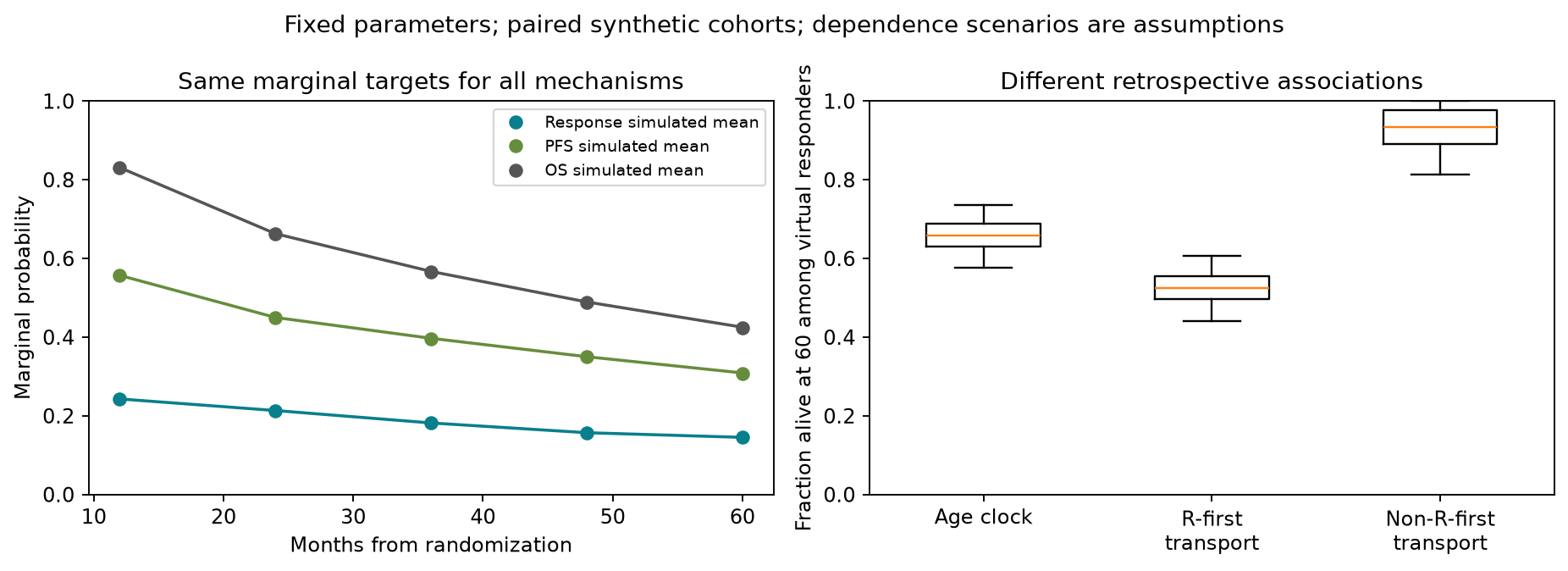

### structural_sensitivity.png

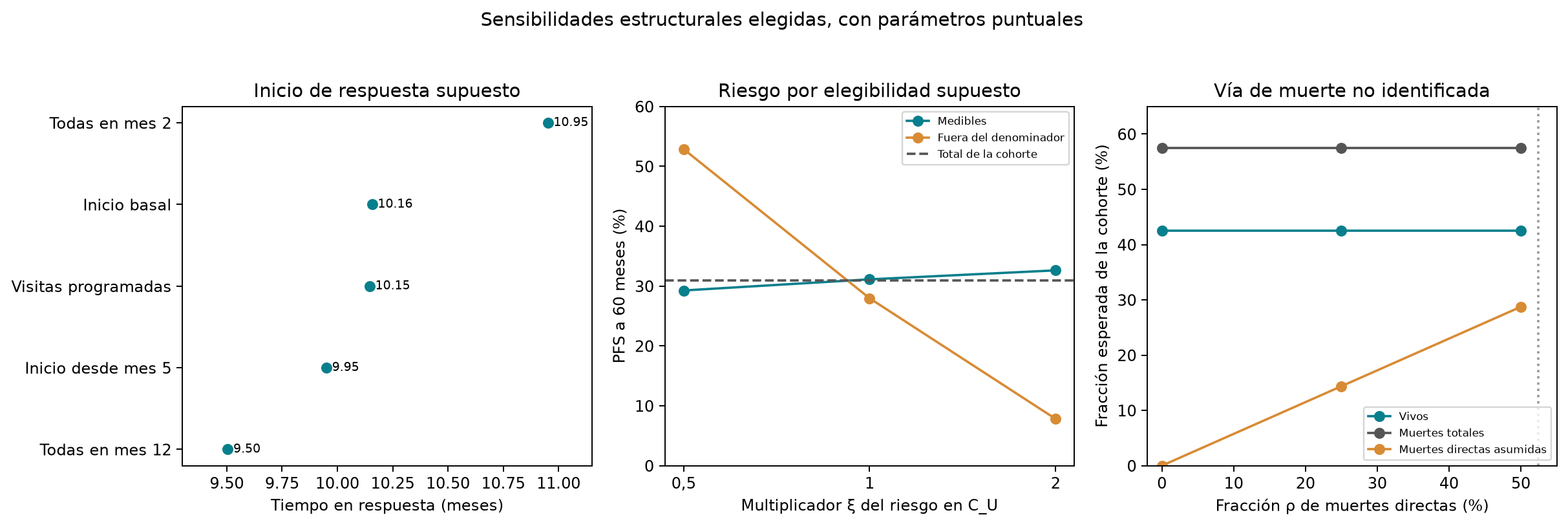

### uncertainty_components.png

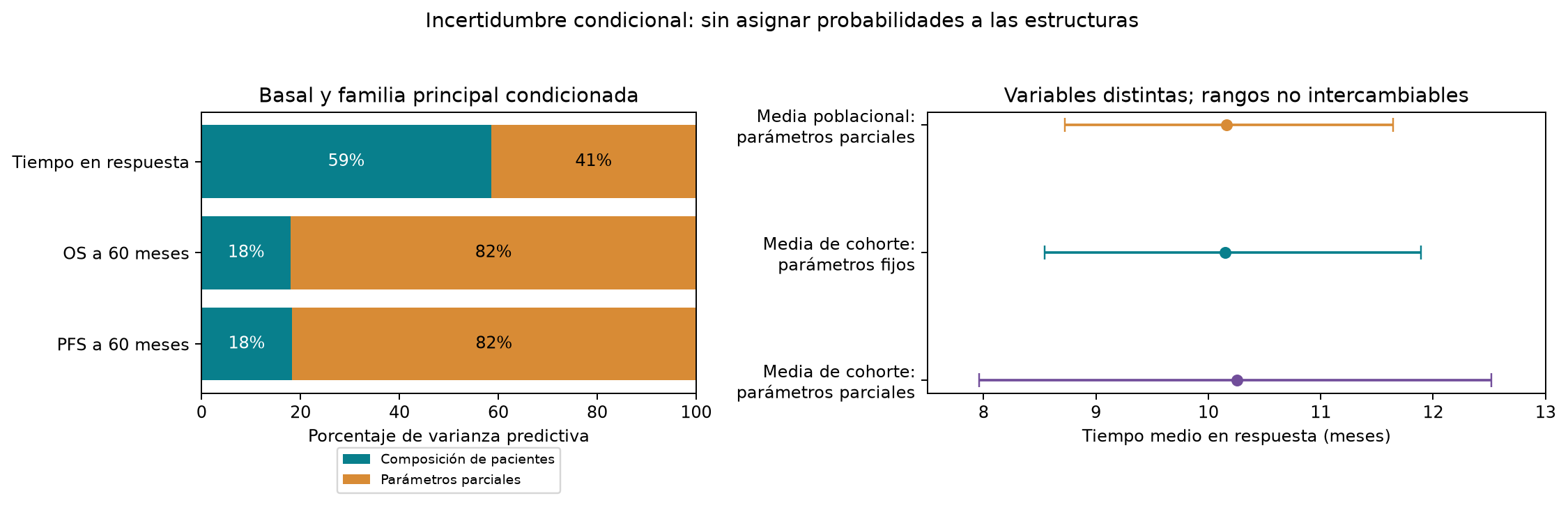
